# ECGs reveal their vendor, yet a frozen model with label-free thresholds estimates NT-proBNP across vendors

**DOI:** 10.64898/2026.12.11.26370235

**Authors:** Han Cui, Yuge Zhu, Chuye Huang, Zixuan Wang, Xin Zhan, Shaojia Huang, Tao Xu

## Abstract

We present CrossBNP, an electrocardiogram (ECG) model that estimates N-terminal pro-B-type natriuretic peptide (NT-proBNP) across vendors, with a label-free deployment protocol that freezes the network and re-sets only the threshold from unlabelled target ECGs. In 20,976 patients on two vendors, the vendor was written into the signal: a classifier identified it from raw waveforms with AUROC 0.997, and from the band-limited input CrossBNP reads with 0.951. CrossBNP nonetheless transferred, estimating log NT-proBNP on the unseen vendor with R^2^ of 0.514 and 0.545, ahead of models of 20 echocardiographic measurements. It read QRS–T geometry distributed over the beat. In 193 patients examined on both vendors, estimated changes tracked measured changes (Spearman 0.45 and 0.40; repeat same-vendor examinations, 0.50 and 0.39), with no detectable offset beyond the measured change. Re-estimating normalisation statistics lowered R^2^ by up to 0.144, whereas re-set thresholds kept sensitivity within 1.6 percentage points of its goal.

## Introduction

Congestion drives symptoms, admissions and deaths in heart failure, yet it is measured with two tests that many points of care lack, a natriuretic peptide assay and an echocardiogram[1, 2]. NT-proBNP tracks symptom severity and short-term prognosis[3]. In heart failure with preserved ejection fraction (HFpEF), where left ventricular ejection fraction (LVEF) is normal by definition, diagnosis rests on the peptide and on echocardiographic markers of filling pressure and atrial load[4–6]. The HFA-PEFF score combines the peptide with left atrial volume, left ventricular mass and tricuspid regurgitation velocity[4], and the H_2_FPEF score adds pulmonary artery systolic pressure (SPAP) to clinical variables[5]. Patients in primary care, emergency triage or remote follow-up often have neither test. The ECG takes seconds, costs little and is recorded almost everywhere, so a ten-second ECG that estimates these congestion markers as continuous quantities would carry an objective congestion estimate to places that have no assay and no echocardiograph.

Deep learning (DL) has moved the ECG a long way towards that goal. Networks applied to the 12-lead ECG detect reduced LVEF[7, 8], diastolic dysfunction with raised filling pressure[9] and pulmonary hypertension[10], stratify the risk of future heart failure[11, 12] and estimate NT-proBNP in population cohorts[13, 14]. The underlying architectures read rhythm and conduction abnormalities at scale[15–17]. Two benchmarks make such estimates interpretable. Vectorcardiographic (VCG) features, such as the spatial QRS–T angle and ventricular gradient reconstructed from the standard leads[18–21], are defined by cardiac physiology rather than by the recording hardware and track remodelling and atrial load in HFpEF[22–24]. The echocardiographic report sets the bar that an ECG estimate of congestion has to clear. These models were developed within one recording system, whereas hospitals replace and mix electrocardiographs over time.

That mismatch is where deployment becomes uncertain. Acquisition hardware writes its own trace into the signal through sampling resolution, analogue filtering and mains notch filters, and clinical recommendations fix minimum frequency limits rather than a common signal chain[25]. Networks learn such acquisition signatures readily[26–28], hidden acquisition bias overstates internal validation[29], and lead I models that held up between hospitals lost accuracy for LVEF, pulmonary pressure, left atrial size and NT-proBNP on consumer devices[30]. A model whose input discloses the electrocardiograph is therefore suspected of failing on the second one. Whether it does, what it reads instead of the device, and what has to change when it moves between two 12-lead hospital devices with identical outcome labels on both sides, have not been reported.

Here we present CrossBNP, a cross-vendor ECG estimator of NT-proBNP, together with a label-free protocol for deploying it on a new electrocardiograph: the network stays frozen and only the decision threshold is re-set from unlabelled ECGs of the new vendor. CrossBNP is an ensemble of ResNet1D-SE networks that reads the band-limited 12-lead waveform with age and sex. We developed and tested it in a single-hospital archive of 24,613 ECG examinations recorded on electrocardiographs from two vendors whose patients differed in acuity. Each examination was paired with NT-proBNP, 20 quantitative echocardiographic measurements, including left atrial diameter (LAD) and SPAP, and New York Heart Association (NYHA) class[31]. We trained on one vendor, tested on the other in both directions and held out the 216 patients examined on both vendors (Fig. 1). First, the vendor is written into the signal, yet CrossBNP transferred its estimate and outperformed models of the echocardiographic measurements. Second, CrossBNP read QRS–T geometry distributed over the beat, which carried NT-proBNP variance that the echocardiographic measurements lacked. Third, the same patients recorded on both vendors received estimates whose difference between the two examinations, net of the measured change, showed no detectable systematic offset, and the cost of moving against target-vendor networks followed the outcome mix of the evaluated cohort. Fourth, label-free re-estimation of the normalisation statistics removed real differences in disease between the cohorts, which is why the protocol freezes the network, and thresholds re-set from unlabelled recordings on the new vendor kept sensitivity within 1.6 percentage points of the goal in all eight settings.

**Table 1.** Cohort flow and characteristics by vendor.

| **Characteristic** | **Vendor G (Nihon Kohden)** | **Vendor M (MedEx)** |
|---|---|---|
| Archive records | 12,195 | 12,418 |
| Excluded: waveform quality | 301 | 551 |
| Excluded: age outside 18–125 years or sex not recorded | 54 | 208 |
| Excluded: echocardiographic quality | 81 | 113 |
| Excluded: patient cluster spanning both vendors (held out) | 460 | 419 |
| Eligible records | 11,299 | 11,127 |
| Patient representatives | 10,519 | 10,457 |
| Curation representatives (training only) | 28 | 20 |
| Target test set, patients | 10,491 | 10,437 |
| Age in the target test set, years, median [IQR] | 62.0 [54.0, 70.0] | 63.0 [54.0, 71.0] |
| Women in the target test set, % | 36.9% | 39.0% |
| LVEF in the target test set, %, median [IQR] | 62.0 [56.0, 64.0] | 61.0 [50.0, 63.0] |
| Exact NT-proBNP in the target test set, pg/mL, median [IQR] | 242.0 [90.0, 1012.8] | 561.7 [147.4, 2594.0] |
| NYHA class III–IV in the target test set, % | 37.9% | 53.4% |
| SPAP reported as 21 mmHg, target-set patients | 4,984 | 3,316 |
| Target test set with preserved EF, patients | 8,691 | 7,881 |
| Exact NT-proBNP in the target test set, patients | 9,566 | 9,784 |
| NT-proBNP exact / below / above assay limit, archive records | 11,113 / 1,050 / 32 | 11,620 / 621 / 177 |
| NT-proBNP above assay limit in the target test set, patients | 24 | 141 |
| Sinus rhythm, representatives | 9,307 (88.5%) | 8,928 (85.4%) |
| Irregular rhythm, representatives | 325 (3.1%) | 465 (4.4%) |
| Indeterminate rhythm, representatives | 812 (7.7%) | 940 (9.0%) |
| Rhythm not classified, representatives | 75 (0.7%) | 124 (1.2%) |
| Median recording duration, s | 10 | 30 |
| Spectral audit: 50-Hz notch depth, dB, median [IQR] | −2.0 [−3.1, −1.2] | −10.7 [−13.3, −9.0] |
| Spectral audit: amplitude LSB, µV, median | 2.50 | 0.81 |

Counts are records unless stated otherwise. Exclusions are applied in the order listed. Patients with records on both vendors (340 clusters, 879 eligible records) were held out of training and of both target test sets, and 216 of them, listed on both vendors in the official patient table with eligible records on both, form the paired set. Target sets exclude the curation representatives, so the two target test sets hold 20,928 patients. Rhythm categories are ECG-derived, and records without valid median-beat QRS boundaries are not classified. Median durations refer to 12,195 vendor-G and 12,414 12-lead vendor-M archive records. The spectral audit used 63 inspected 12-lead waveforms. EF, ejection fraction; LSB, least significant bit.

**Fig. 1.**
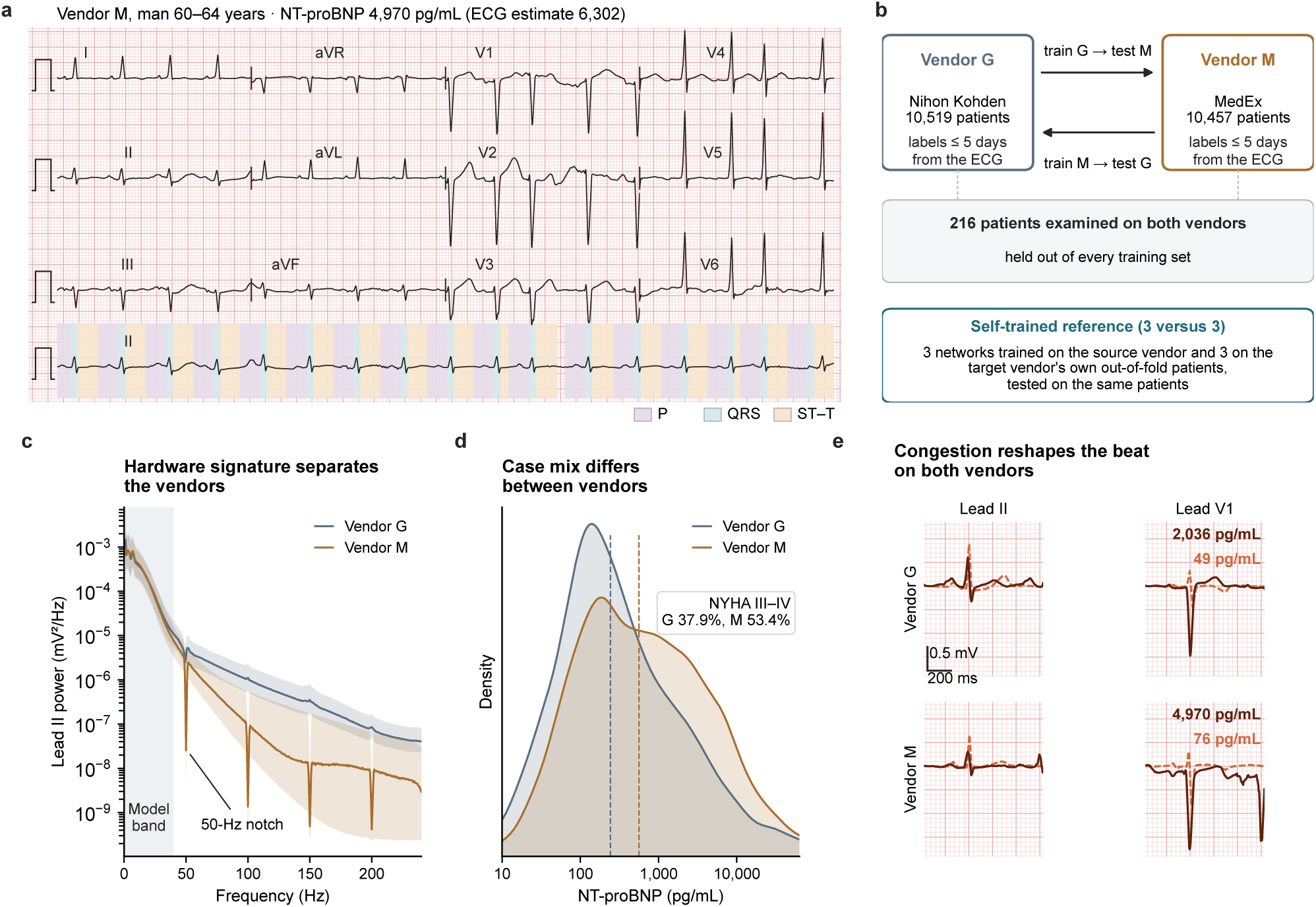
Two electrocardiograph vendors differ in hardware and in patients. **a**, Ten-second 12-lead ECG of a vendor-M patient with high NT-proBNP, shown at 25 mm/s and 10 mm/mV after band-limiting, with 1-mV calibration pulses. The lead II rhythm strip shades the P wave and PR segment, the QRS complex and the ST–T segment of the beats as delineated on the record’s median beat. The ECG estimate is that of the networks trained on vendor G. **b**, Design: networks are trained on one vendor with 3-fold out-of-fold predictions and tested on the other in both directions (G*→*M, M*→*G); the NT-proBNP, echocardiogram and NYHA class of a record were acquired within 5 days of its ECG. The 216 patients examined on both vendors are held out of every training and test set. The target-vendor reference compares three cross-vendor networks with three networks trained on the target vendor’s own out-of-fold patients, on the same target patients. **c**, Lead II power spectral density of the unfiltered recordings of the patient representatives, median and interquartile range per vendor. The shaded band is the network input band of 0.67–40 Hz, and vendor M carries a deep 50-Hz notch with harmonics. **d**, Distribution of measured NT-proBNP (exact values, 10–63,000 pg/mL shown) in the two target test sets, with medians (dashed) and the proportion of NYHA class III–IV. **e**, Congestion reshapes the beat on both vendors: median beats in leads II and V1 of a patient with low (dashed) and a patient with high (solid) NT-proBNP per vendor (vendor G, 49 and 2,036 pg/mL; vendor M, 76 and 4,970 pg/mL); scale bar, 200 ms and 0.5 mV.

## Results

### Two electrocardiograph vendors differ in hardware and in patients

The archive held 24,613 records, 12,195 acquired on vendor G (Nihon Kohden) and 12,418 on vendor M (MedEx), from 23,236 patients according to the data release. Patient identity combined the release’s table of repeated patients with record linkage (Methods). After waveform, age, sex and echocardiographic checks and removal of 340 clusters that spanned both vendors, 20,976 patient representatives remained, 10,519 on vendor G and 10,457 on vendor M (Table 1). We formed a paired set from the 216 patients listed on both vendors in the release who had eligible records on both, and held it out of training and of every main test set.

The two vendors differed in patients as well as in hardware. NYHA class III–IV and NT-proBNP values above the assay limit were more frequent on vendor M, and median NT-proBNP was 562 against 242 pg/mL. The vendor-M recordings carried a deep 50-Hz notch with harmonics and less high-frequency power (Fig. 1c,d and Table 1). A transfer therefore moved a model to a new device and a new case mix together. The test sets comprised 10,437 patients for transfer from G to M (G*→*M) and 10,491 for M*→*G, of whom 7,881 and 8,691 had preserved ejection fraction. Most patients were in ECG-classified sinus rhythm on both vendors (Supplementary Table S14). Yet the beat itself changed with NT-proBNP in the same way on both vendors (Fig. 1e). Three questions follow. Does a network trained on one vendor read the hardware or the heart? When device and patients change together, should the network be adapted or frozen? And where should its threshold go on a new vendor that has no labels? We first asked whether the estimate transfers at all.

**Fig. 2.**
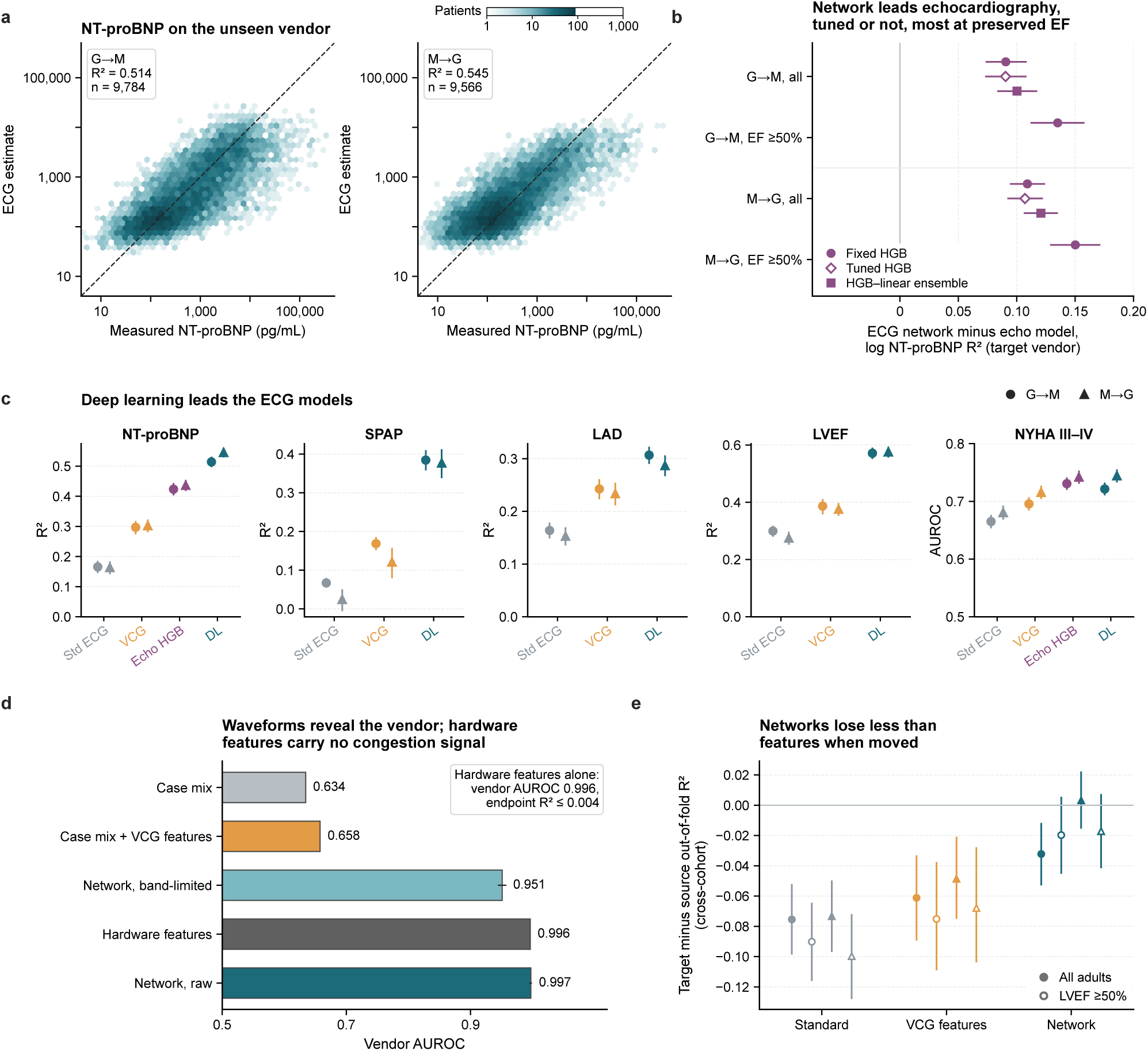
The signal identifies the vendor, yet CrossBNP transfers its estimate. **a**, ECG estimate against measured NT-proBNP on the target vendor for CrossBNP, the band-limited ResNet1D-SE ensemble of nine networks (three seeds, three folds), overall cohort, exact NT-proBNP values, for G*→*M and M*→*G; hexagon shading is the logarithm of the patient count and the dashed line marks identity. **b**, Lead of the network over the gradient-boosting (HGB) model of age, sex and 20 echocardiographic measurements in target R^2^ for log NT-proBNP, overall and in preserved ejection fraction (LVEF *≥*50%), with the tuned HGB model and the HGB–linear ensemble overlaid (Supplementary Tables S11 and S35 and Fig. S2); paired 95% patient-cluster bootstrap CIs. **c**, R^2^ (log NT-proBNP, SPAP, LAD, LVEF) or AUROC (NYHA class III–IV) on the target vendor for the standard ECG model (Std ECG), the VCG-feature model, the echocardiographic HGB model (Echo HGB; fitted for log NT-proBNP and NYHA class) and the network (DL). Preserved ejection fraction and the other three network configurations are in Supplementary Table S2, and the SPAP estimate is in Supplementary Fig. S6. **d**, The signal identifies the vendor: AUROC of vendor classifiers, trained on both vendors with vendor labels, in the held-out probe set of 4,098 patients, for a case-mix model, the case-mix model with 52 VCG and waveform features, three hardware spectral features, and networks reading the band-limited input of CrossBNP (AUROC 0.951) or the raw waveform (0.997). The card gives the hardware features alone, which identify the vendor (AUROC 0.996) but reach a target R^2^ of at most 0.004 for the endpoints (Supplementary Tables S4 and S13). **e**, Target minus source out-of-fold R^2^ (cross-cohort) for log NT-proBNP of the standard ECG, VCG-feature and network models; filled symbols, all adults; open symbols, LVEF *≥*50%; network target values average nine networks and source values three, one out-of-fold network per seed (Supplementary Table S6). Circles mark G*→*M and triangles M*→*G throughout. Intervals are 95% patient-cluster bootstrap CIs.

### The signal identifies the vendor, yet CrossBNP transfers its estimate

We built CrossBNP from ResNet1D-SE networks[32, 33] with band-limited input and compared it with InceptionTime1D networks[34] and with raw input, training every configuration on one vendor with three seeds and three folds. Across the double shift of device and patients, CrossBNP estimated log NT-proBNP on the other vendor with R^2^ of 0.514 (G*→*M) and 0.545 (M*→*G), and with R^2^ of 0.425 and 0.436 in preserved ejection fraction (Fig. 2a and Supplementary Table S2). The mean absolute error was 0.45 and 0.43 log10 units, a typical factor of 2.8 and 2.7 between estimate and measured value. CrossBNP estimated SPAP with R^2^ of 0.385 (G*→*M) and 0.377 (M*→*G), or 0.32 to 0.33 without the patients recorded at 21 mmHg, estimated LVEF and LAD, and discriminated NYHA class III–IV in both directions (Fig. 2c, Supplementary Fig. S6 and Table S2). The networks outperformed a standard ECG model of age, sex and 6 conventional measurements in 80 of 80 paired comparisons, and a VCG-feature model that added vectorcardiographic, right-heart and rhythm-gated atrial features in 75 of 80, counting comparisons in which the lower bound of the 95% confidence interval (CI) lay above zero (Supplementary Fig. S1 and Tables S2, S4 and S34). For log NT-proBNP they also outperformed a histogram-based gradient boosting (HGB) model of age, sex and the 20 echocardiographic measurements in 16 of 16 comparisons, with paired 95% CIs above zero (Fig. 2b,c, Supplementary Fig. S2 and Tables S11 and S12). The lead held against stronger versions of that model. With the E/A ratio and left ventricular mass added and tuning on the source vendor, the HGB model trailed CrossBNP by 0.090 (95% CI 0.073 to 0.108) in G*→*M and 0.107 (0.092 to 0.122) in M*→*G. As an HGB–linear ensemble, it trailed by 0.100 (0.083 to 0.117) and 0.121 (0.106 to 0.135) (Supplementary Table S35). In preserved ejection fraction, where the echocardiographic model reached R^2^ of only 0.290 and 0.286, the lead widened to 0.135 (0.112 to 0.158) and 0.150 (0.129 to 0.172; Fig. 2b and Supplementary Table S11). The lead over the VCG-feature model also held without the target patients who might have a repeat record on the other vendor (grey-zone candidates; Methods): for log NT-proBNP it rose from +0.22 to +0.30 in G*→*M and was +0.22, against +0.24 in the full set, in M*→*G (Supplementary Note 1 and Table S9).

The vendor is written into the signal itself. A vendor classifier identified it from the raw waveform with an area under the receiver operating characteristic curve (AUROC) of 0.997 in a held-out probe set of 4,098 patients, and from the very band-limited input that CrossBNP reads with AUROC 0.951. Three hardware spectral features alone identified it with AUROC 0.996 but reached a target R^2^ of at most 0.004 for the endpoints (Fig. 2d and Supplementary Tables S4 and S13). CrossBNP nonetheless transferred. Measured as target minus source out-of-fold (OOF) R^2^, the change on moving between vendors was smaller for the networks than for the VCG-feature model in 16 of 16 comparisons for log NT-proBNP and in 16 of 16 for SPAP (Fig. 2e and Supplementary Table S6). Adding 52 waveform features to a case-mix model raised vendor AUROC by only 0.0234. Band-limiting the input to a band of 0.67 to 40 Hz lowered vendor AUROC by 0.032 to 0.046 and reduced the source-to-target loss for log NT-proBNP from M to G (Supplementary Fig. S4 and Tables S6 and S13). What does CrossBNP read when it estimates NT-proBNP?

### CrossBNP reads QRS–T geometry distributed over the beat

We related the CrossBNP estimate of NT-proBNP to 36 conventional and vectorcardiographic features in six groups. A ridge model of the features, fitted on the source vendor, explained 58% of the variance of the network estimate on the target vendor in both directions, and gradient boosting on the same features 73% (G*→*M) and 74% (M*→*G). In a Shapley decomposition, the QRS–T geometry and repolarisation group carried the largest share in both directions, 38% to 40% for the network estimate and 37% to 39% for measured NT-proBNP (Fig. 3b). Shares are taken over the gain above an intercept-only model (Methods). The group comprises the spatial QRS–T angles, ventricular gradient, T-to-QRS ratio and Fridericia-corrected QT interval. The raw beats showed the same pattern: averaged by NT-proBNP quartile, T-wave amplitude in leads II and V5 was lower in the highest than in the lowest quartile on both vendors (Fig. 3a). The features did not exhaust CrossBNP, which added 0.22 to 0.24 to the target R^2^ of the features for log NT-proBNP, whereas the features added nothing to CrossBNP (Supplementary Table S16).

Occlusion placed the dependence in the cardiac cycle. Replacing the QRS complexes with straight lines at test time lowered target R^2^ for log NT-proBNP by 0.31 to 0.46, and replacing the ST–T segments lowered it by 0.08 to 0.11. By contrast, a QRS-length window shifted by half a cardiac cycle changed it by less than 0.01 (Fig. 3c). Networks retrained with the QRS complexes replaced by straight lines lost only 0.04 to 0.06 of target R^2^ (Fig. 3d). The information is distributed over the beat, and the rest of the cycle carries most of it once the QRS complex is withheld.

The ECG estimate also carried information that the echocardiographic report did not. In a commonality analysis of target NT-proBNP, the network estimate explained 0.17 to 0.21 of the variance beyond 12 echocardiographic filling and systolic measurements, age and sex, whereas the measurements added at most 0.038 beyond the network (Fig. 3e). In preserved ejection fraction the variance they shared came mainly from filling rather than systolic measurements (Supplementary Note 2 and Table S20). Adjusted for age and sex, the estimate and measured NT-proBNP correlated with all 12 echocardiographic measurements in the same direction (Fig. 3f). If CrossBNP reads the heart rather than the device, the same heart recorded on the other device should receive the same estimate. Does it, and where does the remaining cost of moving come from?

**Fig. 3.**
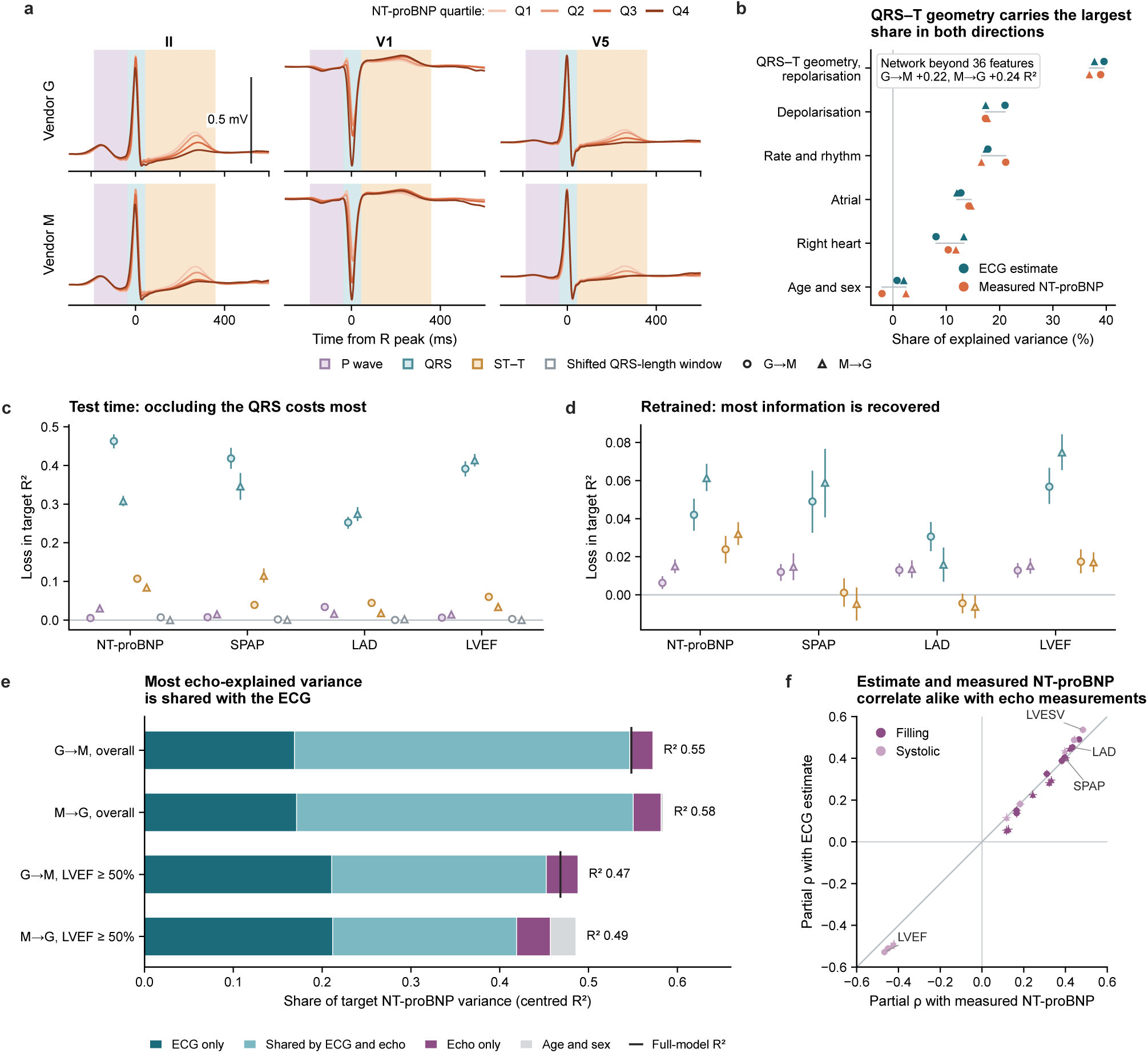
CrossBNP reads QRS–T geometry distributed over the beat. **a**, Population-averaged band-limited beats in leads II, V1 and V5 by quartile of measured NT-proBNP per vendor, aligned at the R peak, with the P (purple), QRS (teal) and ST–T (amber) windows shaded. **b**, Share of the explained variance by feature group (Shapley decomposition over the gain above an intercept-only model) for the network estimate (teal) and for measured NT-proBNP (coral), over 36 conventional and vectorcardiographic features in six groups. The card gives the target R^2^ that the network adds to the features for log NT-proBNP, 0.22–0.24 (Supplementary Table S16). **c**, Loss in target R^2^ when a segment of the beats is replaced by a straight line at test time, or a window of QRS length shifted by half a cardiac cycle. P-wave and ST–T length controls are in Supplementary Table S33. **d**, Loss in target R^2^ for networks retrained with the segment replaced in the source and target recordings. **e**, Commonality partition of the target R^2^ of log NT-proBNP among the network estimate and the echocardiographic filling and systolic measurements, after centring residuals on the target mean: variance unique to the network (ECG only), shared by the network and the measurements, and unique to the measurements (echo only). Where the age–sex term is negative it reduces the total, so the black line, which marks the full-model R^2^, can end short of the bar. In preserved ejection fraction the shared part comes mainly from the filling measurements (Supplementary Note 2 and Table S20). **f**, Partial Spearman correlation, adjusted for age and sex, of the network estimate and of measured NT-proBNP with 12 echocardiographic measurements. SPAP, LAD, LVEF and left ventricular end-systolic volume (LVESV) are labelled. Circles mark G*→*M and triangles M*→*G. Intervals are 95% patient-cluster bootstrap CIs.

### Two examinations of the same patient show no detectable offset beyond the measured change, and the cost follows the outcome mix

The paired set offered something the single-vendor literature lacks: patients whose ECG was recorded on both vendors. We studied the 193 with exact NT-proBNP on both examinations. The change in the CrossBNP estimate between the two examinations correlated with the change in measured log NT-proBNP, with a Spearman correlation of 0.45 (95% CI 0.32 to 0.56) for the G*→*M networks and 0.40 (0.27 to 0.52) for the M*→*G networks. Repeat examinations on one vendor gave 0.50 (0.41 to 0.57) in 371 patients and 0.39 (0.30 to 0.48) in 381, so a change of vendor between two examinations tracked the measured change about as closely as a repeat examination on the same vendor (Fig. 4a,b; size strata of the measured change in Supplementary Table S29).

**Fig. 4.**
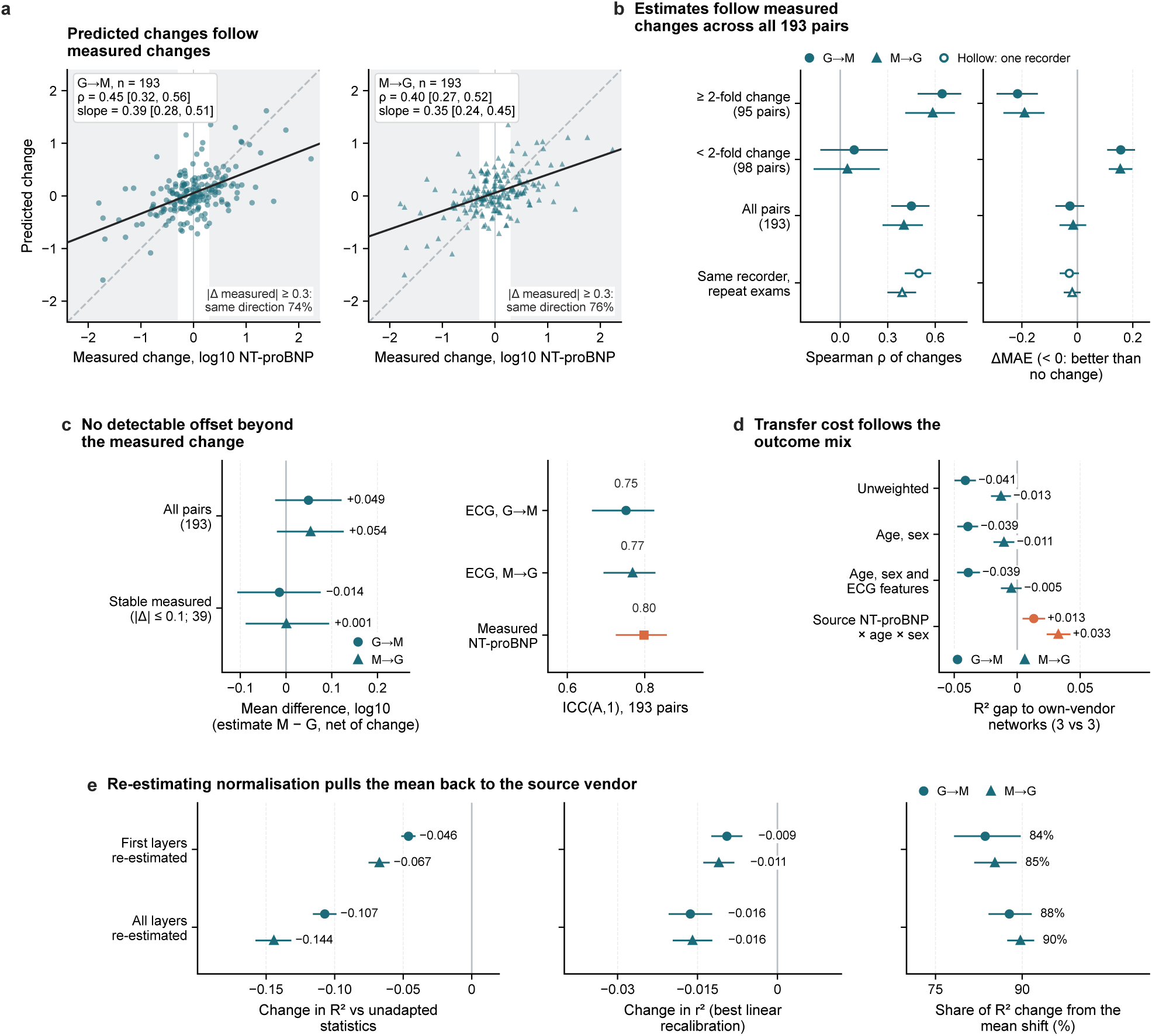
Two examinations of the same patient show no detectable offset beyond the measured change, and the cost follows the outcome mix. a, Change in the estimate against the change in measured log10 NT-proBNP (vendor-M minus vendor-G examination) in the 193 patients examined on both vendors with exact NT-proBNP on both, for both directions. The light band marks a measured change of at least 0.3 log10 units (twofold), and corner labels give the proportion of these pairs changing in the same direction. b, Spearman correlation and mean absolute error of the predicted change minus that of no change (negative favours the model) in all 193 pairs, for repeat examinations on one vendor (371 and 381 patients) and in the size strata of the measured change, at least twofold (95 pairs) and below it (98 pairs; Supplementary Table S29). c, Mean difference between the two examinations: mean residual (predicted minus measured change) in the 193 pairs; mean vendor-M minus vendor-G estimate in the 39 patients whose measured NT-proBNP changed by at most 0.1 log10 units; and ICC(A,1) of the two estimates and of the two measured values in the 193 pairs. In the 216 paired patients, the Bland–Altman limits of agreement of the two estimates were *−*0.779 to +0.883 (G*→*M) and *−*0.711 to +0.826 log10 units (M*→*G; Supplementary Fig. S7a,b and Table S15). d, Difference in target R^2^ for log NT-proBNP between cross-vendor and target-vendor ensembles of three networks each, on the same target patients, unweighted and weighted to the source vendor’s age and sex, ECG-observable features, or joint distribution of measured NT-proBNP, age group and sex (Supplementary Tables S31 and S32). e, Change in target R^2^ of ensembles of three networks after re-estimating batch-normalisation statistics (AdaBN) on the shallow layers or on all layers in the 80% scoring subset (7,877 and 7,689 patients with exact values), and the share of the loss due to the mean estimate (Supplementary Tables S22 and S22b). Circles mark G*→*M and triangles M*→*G. Intervals are 95% patient-cluster bootstrap CIs.

Net of the measured change, the two examinations showed no detectable systematic offset. The mean residual, predicted minus measured change, was +0.049 (95% CI *−*0.024 to +0.121) for the G*→*M networks and +0.054 (*−*0.020 to +0.126) for the M*→*G networks, so any systematic offset was at most 0.12 and 0.13 log10 units at the upper confidence bound. In the 39 patients whose measured NT-proBNP changed by at most 0.1 log10 units, the mean estimate on the vendor-M recording differed from that on the vendor-G recording by *−*0.014 (*−*0.106 to 0.076) and 0.001 (*−*0.088 to 0.094). The between-patient standard deviation of the estimate was about 0.6 (Fig. 4c and Supplementary Table S29). The two estimates of a patient agreed with an intraclass correlation of 0.75 and 0.77 in the 193 patients, close to the 0.80 of the measured peptide between the same two examinations (Fig. 4c, Supplementary Fig. S7c and Table S29). In all 216 patients the intraclass correlation was 0.78 (0.71 to 0.84) and 0.80 (0.73 to 0.85; Supplementary Table S15).

The strictest reference for a cross-vendor estimate is a network trained on the target vendor itself. We compared the two on the same target patients with three networks per side, so that ensemble size favours neither, and fitted each target-vendor network on two thirds of that vendor’s patients. For log NT-proBNP, cross-vendor networks gave R^2^ of 0.501 against 0.542 in G*→*M, a difference of *−*0.041 (95% CI *−*0.050 to *−*0.033). In M*→*G they gave 0.533 against 0.546, a difference of *−*0.013 (*−*0.021 to *−*0.005; Fig. 4d and Supplementary Table S31). The G*→*M cost is 2.7 times the difference between two trainings of the same recipe (0.015; Supplementary Table S25). Weighting the target patients to the source vendor’s age and sex or to its ECG-observable profile, neither of which involves the outcome, left the G*→*M difference at *−*0.038 to *−*0.039 and the M*→*G difference at *−*0.011 to *−*0.005. Recalibrating both network types on the target patients absorbed 34% and 27% of the difference (Supplementary Note 6). Weighted to the source vendor’s joint distribution of measured NT-proBNP, age and sex, the cross-vendor networks exceeded the target-vendor networks in R^2^ by +0.013 (95% CI +0.004 to +0.022) in G*→*M and +0.033 (+0.023 to +0.042) in M*→*G (+0.012 and +0.031 with measured NT-proBNP alone), while the squared correlation, which removes the mean bias, differed by *−*0.010 (*−*0.017 to *−*0.002) in G*→*M and +0.005 (*−*0.003 to +0.013) in M*→*G. Under this weighting the AUROC differences at 300 pg/mL were *−*0.002 (*−*0.005 to +0.002) and *−*0.003 (*−*0.007 to 0.000; Fig. 4d and Supplementary Table S32). The size and the sign of the cost follow the outcome mix of the evaluated cohort.

Label-free adaptation made the move worse. We re-estimated the batch-normalisation statistics of the source networks on unlabelled target recordings[35]. Relative to the unadapted networks, target R^2^ fell by 0.046 (G*→*M) and 0.067 (M*→*G) for the shallow layers and by 0.107 and 0.144 for all layers (Fig. 4e and Supplementary Table S22). Of this loss, 84% to 85% with the shallow layers and 88% to 90% with all layers re-estimated came from the mean estimate being pulled back to the source vendor’s level. Against the measured mean, it moved from *−*0.09 to *−*0.27 log10 units in G*→*M and from +0.05 to +0.30 in M*→*G. The squared correlation of estimate and measured value fell by only 0.009 to 0.016 (Supplementary Table S22b). Re-estimating all layers moved the mean estimate by 0.18 and 0.24 log10 units. This exceeds the upper bound of 0.12 to 0.13 for a systematic offset between two examinations of the same patients, so the alignment also removed real differences in disease between the two cohorts. CrossBNP therefore deploys as a frozen network, which leaves one quantity that must move with the new vendor: the threshold.

### Thresholds move to a new device without its labels

Clinicians act on NT-proBNP at fixed cut-points. On the unseen vendor, the CrossBNP estimate separated NT-proBNP of at least 300 pg/mL with AUROC of 0.873 to 0.887. It exceeded the standard ECG model by 0.12 to 0.15 AUROC at 125 and 300 pg/mL, and at a cut-point of 220 pg/mL taken from HFA-PEFF[4] in preserved ejection fraction and sinus rhythm, in both directions (Fig. 5a and Supplementary Table S17). Deciles of the estimate ordered the mean measured values monotonically within the assay range, and the mean estimate lay within 0.1 log10 units of the measured values, with calibration slopes of 0.95 and 1.07[36] (Supplementary Fig. S5a). At 300 pg/mL CrossBNP gave a higher net benefit than the standard ECG model and than classifying the whole cohort as elevated at threshold probabilities of 0.07 to 0.60 (Supplementary Fig. S3). The estimate also identified congestion on the echocardiogram, separating SPAP of at least 40 mmHg with AUROC of 0.80 to 0.84 and coming within 0.025 AUROC of measured NT-proBNP for six echocardiographic labels (Supplementary Fig. S5b and Table S18). Added to age, sex and measured NT-proBNP, the network estimates of NT-proBNP, SPAP and LAD raised the AUROC for the six labels in both directions, by 0.034 to 0.055 for raised pulmonary pressure (Fig. 5b). The estimate rose across NYHA classes I to IV (Jonckheere–Terpstra *P* < 0.001 in both directions). For NYHA class III–IV, the ECG probability raised the AUROC of an age, sex and echocardiography model from 0.742 to 0.758 on vendor G and from 0.730 to 0.747 on vendor M. With ECG scores from networks that had never seen the evaluated patients, the gain was 0.013 to 0.017 (Supplementary Fig. S5c and Table S27). A cut-off set on the source vendor for a fixed sensitivity does not keep that sensitivity on the other vendor. Applied unchanged, a threshold set for 95% or 90% sensitivity gave 0.97 and 0.94 to 0.95 in G*→*M and 0.89 to 0.90 and 0.82 to 0.83 in M*→*G, 2.4 to 8.5 percentage points from the goal (Fig. 5d). We re-set the threshold from unlabelled target scores alone. The method calibrates the source scores to the probability of a raised NT-proBNP, applies the calibration to the unlabelled target scores and sets the threshold at which the expected sensitivity equals the goal. We applied it to a random fifth of the target patients and scored it on the other four fifths, which were never used to choose the threshold. For the cut-points of 125 and 300 pg/mL and the goals of 95% and 90%, the measured sensitivity lay within 1.6 percentage points of the goal in all eight cells. It lay 0.7 to 1.6 points below the goal in G*→*M and 0.2 to 0.6 points above it in M*→*G. At 300 pg/mL and a 95% goal it was 0.938 (95% CI 0.926 to 0.946) and 0.952 (0.938 to 0.961). With target ensembles of nine networks, the largest deviation was 1.2 points and all eight intervals contained the goal (Fig. 5d and Supplementary Table S28).

**Fig. 5.**
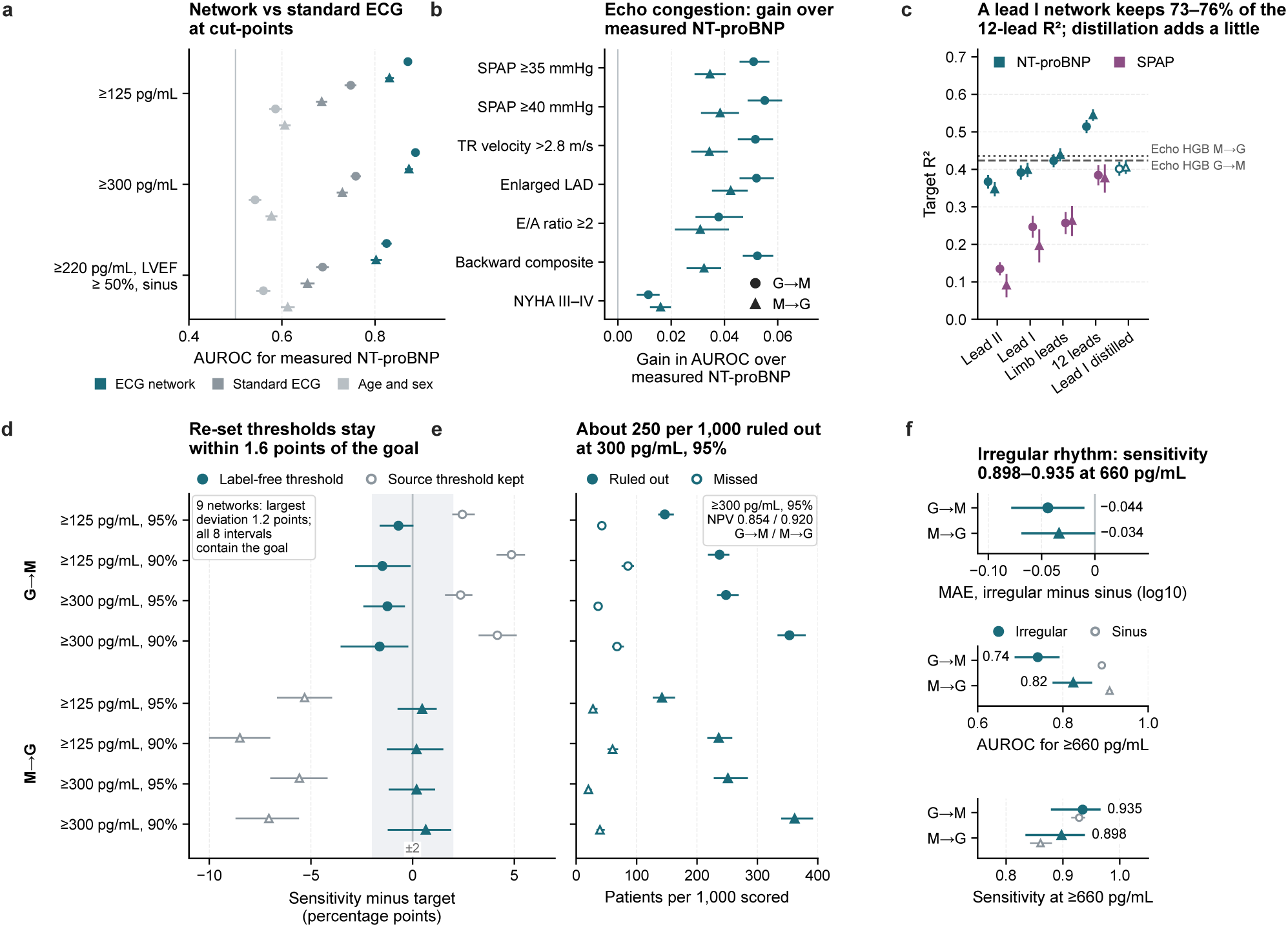
Thresholds move to a new device without its labels. **a**, AUROC for NT-proBNP of at least 125 and 300 pg/mL (overall cohort) and of at least 220 pg/mL (preserved ejection fraction, ECG-classified sinus rhythm; cut-point as in HFA-PEFF) for CrossBNP (ECG network), the standard ECG model and the age–sex model. **b**, Gain in AUROC from adding the CrossBNP estimates of NT-proBNP, SPAP and LAD to age, sex and measured NT-proBNP, for the echocardiographic congestion labels (SPAP *≥*35 or *≥*40 mmHg, tricuspid regurgitation (TR) velocity >2.8 m/s, enlarged LAD, E/A *≥*2 and a composite backward congestion label; Methods) and for NYHA class III–IV. **c**, Target R^2^ of networks on lead II, lead I, the six limb leads and twelve leads for log NT-proBNP and SPAP, with the lead I network distilled from the twelve-lead networks (Supplementary Tables S20 and S24). The horizontal lines mark the log NT-proBNP R^2^ of the echocardiographic HGB model (dashed, G*→*M; dotted, M*→*G; Supplementary Table S11). **d**, Sensitivity minus goal for thresholds re-set from unlabelled target scores (filled) and for the source threshold applied unchanged (open), at 125 and 300 pg/mL and goals of 90% and 95%; shaded band, *±*2 percentage points; target ensembles of three networks; the panel note gives the nine-network result (Supplementary Table S28). **e**, Per 1,000 scored patients, the number below the re-set threshold (ruled out, filled) and the number with measured NT-proBNP at or above the cut-point who scored below the threshold (missed, open), with a card giving the negative predictive value for measured NT-proBNP at or above the cut-point. **f**, ECG-classified irregular rhythm: difference in mean absolute error against sinus-rhythm patients standardised to the same distribution of measured NT-proBNP (Supplementary Table S30), and AUROC and sensitivity at 660 pg/mL with a threshold set on source-vendor recordings of the same rhythm (sensitivity 0.935 in G*→*M and 0.898 in M*→*G; Supplementary Table S36). Sinus rhythm is shown as a grey reference. Calibration, echocardiographic-label AUROC and the NYHA increment: Supplementary Fig. S5a–c; subgroups and further irregular-rhythm metrics: Supplementary Fig. S8a–c. Circles mark G*→*M and triangles M*→*G. Intervals are 95% patient-cluster bootstrap CIs.

These thresholds rule out a raised NT-proBNP on a vendor whose labels were never used. At 300 pg/mL and a 95% goal, with ensembles of three networks, 248 per 1,000 scored patients fell below the re-set threshold in G*→*M (95% CI 233 to 269) and 251 in M*→*G (228 to 284). The negative predictive values for measured NT-proBNP of at least 300 pg/mL were 0.854 and 0.920. Per 1,000 scored patients, 36 and 20 had measured NT-proBNP of at least 300 pg/mL and scored below the threshold. At a 90% goal the share rose to 353 and 362 per 1,000, and across the eight cells the thresholds ruled out 142 to 362 of every 1,000 scored patients (Fig. 5e and Supplementary Table S28).

The same networks extend to reduced lead sets and irregular rhythm. Networks retrained on the six limb leads kept 81% to 82% of the twelve-lead R^2^ for log NT-proBNP, and networks on lead I alone kept 73% to 76%. Distilling the twelve-lead networks into a lead I network raised the retained share to 75% to 78% (Fig. 5c and Supplementary Tables S20 and S24). Lead I outperformed lead II for log NT-proBNP, SPAP and LVEF in both directions. In ECG-classified irregular rhythm, the mean absolute error differed from that of sinus-rhythm patients weighted to the same distribution of measured NT-proBNP by *−*0.044 (95% CI *−*0.078 to *−*0.010) in G*→*M and *−*0.034 (*−*0.069 to 0.000) in M*→*G (Fig. 5f, Supplementary Note 3 and Table S30). NT-proBNP varied less in these patients, with a variance of 0.31 against 0.73 log10 units squared in G*→*M. The within-group R^2^ is therefore low there, as it is for sinus-rhythm patients weighted to the same distribution (*−*0.052; Supplementary Table S30). The estimate kept its ranking, with an AUROC of 0.76 for 300 pg/mL in 464 patients and a Spearman correlation of 0.46 in the 457 with exact values (Supplementary Fig. S8b,c). At the NT-proBNP cut-point of 660 pg/mL used for patients in atrial fibrillation[4], the estimate reached an AUROC of 0.74 in G*→*M and 0.82 in M*→*G in irregular rhythm. A threshold set on source-vendor recordings of the same rhythm reached sensitivities of 0.935 and 0.898 at specificities of 0.240 and 0.526 (Fig. 5f and Supplementary Table S36). Error by age, sex, rhythm and LVEF subgroup is in Supplementary Fig. S8a and Table S19, multi-window averaging in Supplementary Table S23 and four training variants in Supplementary Table S24.

## Discussion

The ECG signal identifies the recording vendor, yet CrossBNP, trained on one vendor, carried its NT-proBNP estimate to the other, in a patient population of different acuity, and a label-free protocol that freezes the network and re-sets only the threshold deployed it on the new vendor without its labels. Earlier AI-ECG work detected reduced LVEF, diastolic dysfunction and pulmonary hypertension[7, 9, 10], stratified future heart failure risk[11, 12] and estimated NT-proBNP within one recording system[13, 14]. It also showed that lead I models built on clinical recordings lose accuracy on consumer single-lead devices while degrading little between hospitals[30]. We add the step between these settings that most hospitals face, a change of 12-lead electrocardiograph, measured in both directions as a continuous estimate, at clinical cut-points, against the echocardiographic report and against the target vendor’s own networks. The signal was strongest relative to the echocardiographic report where diagnosis is hardest: in patients with LVEF of at least 50%, whose diagnostic scores rest on indirect markers[4, 5], the lead of the ECG over the 20 echocardiographic measurements widened rather than narrowed.

CrossBNP reads QRS–T geometry distributed over the beat rather than the device. Spatial QRS–T geometry carried the largest share of the estimate and of measured NT-proBNP in both directions. It widens with remodelling and peptide levels in HFpEF[22] and carries prognostic information in the general population[20, 21], and the averaged beats showed lower T waves at higher NT-proBNP on both devices. CrossBNP went beyond these features and did not depend on any single segment: retrained without the QRS complex, it recovered most of the information from the rest of the cycle. On the echocardiogram, the estimate shared its variance with filling rather than systolic measurements in preserved ejection fraction, the backward congestion axis that also explained NT-proBNP in these patients. It also carried a further share of NT-proBNP variance that no echocardiographic measurement supplied. The ECG, the assay and the echocardiogram therefore carry partly different information on the same patients, and the ECG estimate adds to the peptide for echocardiographic congestion and to the echocardiographic report for NYHA class.

Two independent lines of evidence place the remaining cost of moving in the evaluated population rather than in the device. First, the cost followed the outcome mix: weighted only by observable age, sex or ECG profile it stayed at *−*0.038 to *−*0.039 in G*→*M and *−*0.005 to *−*0.011 in M*→*G, and weighted to the source vendor’s joint distribution of measured NT-proBNP, age and sex it reversed in sign, leaving a difference in squared correlation of only *−*0.010 in G*→*M and +0.005 in M*→*G. Second, holding the patient fixed, the same patients recorded on both vendors received estimates with no detectable systematic offset between the two examinations net of the measured change, with an agreement close to that of the measured peptide between the same two examinations, and the change in the estimate between vendors followed the measured change about as closely as between repeat examinations on one vendor. Label-free domain adaptation[35] assumes that the difference between source and target features is nuisance. Between vendors that serve patients of different acuity it is not, and re-estimating normalisation statistics on unlabelled target recordings removed the real difference in disease along with any device effect. This is why the deployment protocol of CrossBNP freezes the network.

For deployment, a hospital that adds a second electrocardiograph should keep CrossBNP frozen and re-set the threshold from unlabelled recordings. A cut-off fixed on one vendor moved with the case mix of the other, whereas a threshold re-set from the unlabelled recordings of about 2,000 patients on the new vendor kept sensitivity within 1.6 percentage points of the goal in all eight settings. At 300 pg/mL and the 95% goal it ruled out a raised NT-proBNP in about a quarter of scored patients. The limb leads and lead I retained most of the twelve-lead information, so lead I wearables start from a lead set that keeps most of the estimate, and irregular rhythm does not exclude a patient. The model takes a ten-second twelve-lead recording with age and sex and needs no manual interpretation of the waveform. Each network stores 4.6 MB (ResNet1D-SE) or 1.0 MB (InceptionTime1D) of weights, so an ensemble of three needs less than 15 MB. In this cohort 61% to 75% of patients had NT-proBNP of at least 125 pg/mL. Screening where an assay or an echocardiogram is unavailable and triage before echocardiography are the next uses to test prospectively. Both vendors came from one hospital, so the shift combined two device families with two patient populations within one institution, and validation in other hospitals and on further electrocardiograph models is the next step.

These results change how a multi-vendor ECG model should be audited. Near-perfect identification of the acquisition source is often read as evidence of shortcut learning[26–28]. Here the outcome models were trained on one vendor at a time, so vendor identity did not by itself separate the training labels. Networks reading the raw waveform, the input from which the vendor was read most easily, transferred better than the vectorcardiographic features. A vendor-identification audit therefore neither certifies nor rules out transfer[29]. The quantity that does is the loss against a network trained on the target vendor, measured with the same number of networks on both sides and read against the outcome mix of the evaluated cohort. We propose this loss, rather than vendor legibility, as the measure by which cross-vendor ECG models should be judged, and re-setting the threshold from unlabelled recordings as the step that accompanies a change of device.

## Methods

### Study cohort and inclusion/exclusion flow

We analysed the ZZU-ZUA Multi-modal Cardiac Database, released by The First Affiliated Hospital of Zhengzhou University and Zhengzhou University of Aeronautics under a CC BY 4.0 licence (Figshare version 4, which includes the official table of repeated patients)[31]. The database comprises examinations performed at The First Affiliated Hospital of Zhengzhou University between January 2018 and December 2025, and the ECG, echocardiogram and NT-proBNP of a record were acquired at most 5 days apart. The release removes patient numbers and examination dates, so the order and spacing of examinations within a patient are unknown. The same group has released paediatric and adult critical-value ECG collections[37, 38]. This database is the one that pairs adult ECGs with echocardiography, NT-proBNP and NYHA class. A record contains a 12-lead resting ECG sampled at 500 Hz, an echocardiographic report with 20 quantitative measurements, an NT-proBNP result and an NYHA class. A record carries no treatment or care-setting information, and the analysis used none. Vendor G records (device code GD, Nihon Kohden) lasted a median of 10 s over 12,195 archive records, and vendor M records (device code MDKS, MedEx) a median of 30 s over 12,414 archive records with 12 leads. We analysed the first 10 s (5,000 samples) of each recording.

We applied exclusions in four steps, in this order. Waveform checks required twelve finite leads of at least 10 s and no flat lead (standard deviation below 10 µV). They excluded saturation plateaus, shorted chest leads and collinear limb leads, required closure of the Einthoven and Goldberger relations and a peak amplitude of at most 15 mV, and required at least 6 consensus beats and at least 3 complete beats clear of the recording margins. Records that passed then had to come from patients aged 18 to 125 years with sex recorded as male or female, and to pass echocardiographic checks, which required values within plausibility bounds for the measurement and ordered ventricular volumes. Last, records of patient clusters that spanned both vendors were removed from the main cohort and kept as the paired set (see below). Eligible records thus had complete waveforms, age, sex and echocardiographic measurements, so the networks received no missing inputs, and each endpoint was analysed in the patients with a valid label for it. Endpoints were log10 NT-proBNP, SPAP, LAD, LVEF and NYHA class III–IV versus I–II. NYHA class was taken as recorded. The data release states that certified cardiologists graded it by the standard classification, and the records do not state whether the graders of NYHA class or of the echocardiographic measurements were blinded to the ECG. All outcomes were recorded in routine care before this analysis. SPAP was reported from the peak tricuspid regurgitation velocity, as four times its square plus an estimated right atrial pressure, and was recorded as 21 mmHg, the value for a velocity of 2.0 m/s, in 32% of vendor-M and 48% of vendor-G target patients. Without these patients, the cross-vendor SPAP R^2^ was 0.324 to 0.330.

We report the study following the TRIPOD+AI statement[39]. We did not calculate a sample size and used all eligible records of the release, and the confidence intervals in Supplementary Table S2 give the resulting precision. We applied no resampling or reweighting for class imbalance. The study was not registered and no protocol was published. No patients or members of the public were involved in the study. The public release does not report the NT-proBNP assay platform. In the target test sets, reported lower limits ranged from 5 to 70 pg/mL (60 pg/mL in 1,148 of 1,413 patients below the limit) and reported upper limits from 15,000 to 350,000 pg/mL (35,000 pg/mL in 93 of 165 patients above it). More than one assay or reporting range was therefore in use, and values reported at a lower or upper limit were treated as censored. We modelled log NT-proBNP on exact values, and results reported below or above the assay limits were analysed with a censored Tobit model in a sensitivity analysis[40]. The preserved-ejection-fraction subgroup comprised patients with LVEF of at least 50%[1, 2]. In this subgroup, both the source and the target vendor were restricted to LVEF of at least 50%, the linear models, networks and stacks were trained and evaluated within the subgroup, and exact NT-proBNP was available for 7,330 G*→*M and 7,790 M*→*G target patients. Left ventricular mass and right atrial area were derived from the reported dimensions (see Derived echocardiographic quantities below)[41].

### Patient identity, cross-vendor split and paired set

The release lists 23,236 patients for 24,613 records. We defined patient identity from two sources on the full archive, before eligibility filtering and before any modelling. The first was the official table of records that belong to the same patient, released with the dataset: 1,188 groups covering 2,565 records, of which 515 records of 231 patients were on both vendors. The second was record-based linkage, which joined two records under three rules. First, their echocardiographic reports were byte-identical, with the same sex and ages within 2 years. Second, they had the same sex, ages within 1 year, seven anatomical echocardiographic dimensions (IVSd, LVPWd, LVIDd, LAD, ascending aorta and the aortic and pulmonary annuli) that differed by at most 2 mm and a median-beat QRS template cosine of at least 0.96. Third, same-vendor records whose archive numbers differed by at most 3 had the same sex, ages within 1 year and a mean difference of at most 3.5 mm across the seven dimensions, together with a maximum difference of at most 3 mm or a QRS cosine of at least 0.85. We took the union of the edges of both sources, and the connected components defined the patient clusters (22,490 clusters, with 2,123 inferred repeat records against 1,377 declared. 38 clusters held five or more records, and the largest held 13 records). Each source missed links that the other found: of the 231 patients with records on both vendors in the official table, the linkage rules connected only 5. Union grouping is the conservative choice, because it can only put more records of a patient on one side. The first eligible record of a cluster in archive order served as its representative. The expected false-match degree, estimated from the tail of QRS similarity between unrelated records, was 0.0098 per record.

Every cluster with records from both vendors (340 clusters, 879 eligible records), including the largest cluster of 13 records, which spanned two vendors, was excluded as a whole from training, early stopping, thresholds, vendor probes and both target test sets. The 216 patients listed on both vendors in the official table with eligible records on both formed the paired set. For each patient and vendor, we took the eligible record with the lowest archive number. Split assertions in the analysis code confirmed that no patient cluster and no official patient appeared on both the source and the target side, and that the paired set did not overlap training or test data. Cross-vendor record pairs with the same sex, ages within 1 year, the seven dimensions differing by at most 3 mm and a QRS cosine of at least 0.85 and below 0.96 marked grey-zone candidates (13,305 records). The flag was carried to the whole patient cluster, and the sensitivity analysis (Supplementary Table S9) removed flagged patients from the target test sets and re-scored the fixed predictions. The 48 representatives used for signal-quality curation were allowed in training but kept out of the test sets, and the split assertions also verified patient disjointness between training, early-stopping and test data.

### Signal harmonization and vectorcardiographic feature extraction

For the VCG features and the band-limited DL input, we filtered the recording with an 8th-order Butterworth band-pass of 0.67 to 40 Hz cascaded with a 50-Hz notch of quality factor 15, applied forward and backward (zero phase, even padding of 1,500 samples) and identically to both vendors. This band is narrower than the 150-Hz upper limit recommended for diagnostic adult ECGs[25] and served to reduce noise and hardware-specific high-frequency content. R peaks were detected on a 9 to 28 Hz band of the independent leads, beats were aligned and baseline-corrected, and median beats were delineated. We reconstructed the vectorcardiogram with the Kors regression matrix[18] and, for comparison, with the inverse Dower matrix[19]. The two QRS-T angles had a Spearman correlation of 0.94 in both vendors.

Ventricular geometry comprised the mean and peak spatial QRS-T angles, the magnitude, azimuth and elevation of the spatial ventricular gradient, T-loop dispersion and the T-to-QRS amplitude ratio[20, 21]. Right-heart features comprised right axis deviation, the V1 R/S ratio and R fraction, V5 and V6 S/R ratios, the anterior T gradient and a right ventricular strain index. Rhythm features were the coefficient of variation and sample entropy of RR intervals, the root mean square of successive RR differences and P-wave presence and consistency. Atrial features were gated by rhythm. P-wave terminal force in V1[23, 24], P-wave duration in lead II, P-wave dispersion and the PR interval entered for sinus rhythm, defined as an RR coefficient of variation below 0.12 with P waves present. Fibrillatory power ratio and dominant frequency in the TQ interval, together with copies of the RR coefficient of variation and sample entropy, entered for irregular rhythm, defined as a coefficient of at least 0.12 without P waves. Remaining delineated records were classified as indeterminate, and records without valid median-beat QRS boundaries were left unclassified. The VCG-feature model combined age, sex, the standard measurements, these feature groups, three rhythm-class flags, the sex-adjusted Cornell product and the transverse axis, 40 inputs in total, as listed in Supplementary Table S1. The ungated comparison model (35 inputs) entered the P-wave and fibrillatory measures without the rhythm gate and without the irregular-rhythm copies and flags, and the standard ECG model used heart rate, QRS duration, Fridericia-corrected QT, frontal axis and the Sokolow–Lyon and Cornell voltages with age and sex.

We fitted the linear models on the source vendor with median imputation plus missing-value indicators, standardisation and ridge or logistic regression. The penalty was chosen from 0.01 to 100 by 5-fold patient-grouped cross-validation within the source vendor. Three hardware features computed on the unfiltered signal, the 80 to 150 Hz power ratio, the 50-Hz notch depth and low-frequency drift, entered no primary outcome model. Fitted alone with the same procedure, they formed the hardware-only control model of Supplementary Table S4. The Tobit model treated NT-proBNP values reported at the lower or upper assay limit as censored at that limit. It was fitted by maximum likelihood on the source vendor with the age–sex, VCG-feature, echocardiographic baseline and congestion inputs, and scored by the mean censored log-likelihood on the target vendor (Supplementary Table S5).

### Rhythm gating and the ungated comparison

The VCG-feature model and the ungated comparison model share the demographic, standard, ventricular, right-heart and rhythm features and differ in how the atrial measures enter. The gate sets the four P-wave measures to missing outside sinus rhythm and the fibrillatory power ratio and dominant frequency to missing outside irregular rhythm. The VCG-feature model also adds three rhythm-class flags and copies of the RR coefficient of variation and sample entropy that are kept within irregular rhythm and set to missing elsewhere. After median imputation with missing-value indicators, these copies act as rhythm-specific RR terms for the 325 vendor-G and 465 vendor-M representatives in irregular rhythm. The P-wave and fibrillatory measures themselves differ between the two encodings only for records with P waves and an RR coefficient of variation of at least 0.12, and for records without P waves and a coefficient below 0.12. The comparison in Supplementary Table S3 therefore tests the gate as a whole: the recoded atrial measures, the rhythm flags and the rhythm-specific RR terms. A fibrillatory power ratio was available for 312 vendor-G and 446 vendor-M representatives (Supplementary Table S14).

### Tobit model and hardware negative control

The Tobit model used the censored values of the full source and target sets and was fitted after median imputation and standardisation. The VCG-feature model had a higher mean censored log-likelihood than the age–sex model in the four splits (Supplementary Table S5). The three hardware features alone gave R^2^ from −0.222 to 0.004 and NYHA AUROC from 0.50 to 0.54 on the target vendor (Supplementary Table S4), although they identified the vendor with AUROC 0.996 (Supplementary Table S13).

### End-to-end 1D deep learning architectures and fusion stacking

Two one-dimensional networks took the 12 *×* 5,000 waveform together with age and sex and predicted the 5 endpoints jointly. ResNet1D-SE[32, 33] used a strided stem convolution with kernel 31 followed by 4 stages of residual blocks with squeeze-and-excitation (reduction 8), widening to 256 channels. InceptionTime1D[34] used two residual groups of three inception blocks with kernels of 9, 19 and 39 samples. Global average and maximum pooling fed a linear head with dropout 0.2. The raw input was the recorded voltage in millivolts, and the band-limited input applied the harmonisation filter described above.

We z-scored continuous targets on the training rows and trained them with masked mean squared error, and we trained NYHA class III–IV with binary cross-entropy. NT-proBNP values reported at an assay limit were masked from the NT-proBNP loss, and the losses of the five outputs were averaged with equal weights. Age, standardised on the training rows, and sex were concatenated with the pooled waveform features before the output layer. Optimisation used AdamW with learning rate 10^−3^, weight decay 10^−3^, cosine annealing to 10^−5^, batches of 128 and up to 25 epochs, with early stopping after 5 epochs without improvement on a patient-disjoint 15% split of the training data. Within the source vendor, we assigned patients to 3 folds. The network trained without a fold predicted that fold, giving OOF predictions, and predicted the target vendor, and target predictions were averaged over the fold networks. We repeated training with 3 seeds (730101 to 730103) and averaged the seed predictions to form the ensembles reported here, nine networks per configuration and direction. CrossBNP is the band-limited ResNet1D-SE ensemble. The networks were trained on NVIDIA A100 graphics processors (80 GB). Four training variants were compared with the main recipe: head-wise comparisons of output heads (a censored-likelihood NT-proBNP head, an ordinal NYHA head and a two-part SPAP head), the training recipe as a whole, weighting of irregular rhythm and lead I distillation (Supplementary Tables S21 and S24). Multi-window averaging scored, for vendor-M recordings (G*→*M), the mean estimate over the up to three 10-s windows of a recording that passed the quality checks, in all 9,784 scored patients (Supplementary Table S23).

The fusion stack was a ridge or logistic model that combined the VCG features with the OOF DL prediction for the same endpoint, with the penalty tuned by patient-grouped cross-validation on the source vendor as for the linear models. It was fitted separately for the three seeds, received the fold-averaged target prediction of its seed at test time, and the three seed predictions were then averaged. For the transfer gap, the DL source estimate used the OOF prediction, one fold prediction per patient and seed, whereas the target estimate averaged the three fold networks. The standard ECG and VCG-feature source estimates came from refits within the same outer folds, and their target estimates from the model fitted on the full source vendor. The stack’s source estimate came from 3-way patient cross-fitting inside the outer folds on the DL predictions of that fold, with fixed penalties (ridge *α* = 10, logistic C = 0.1) and about two ninths of the source patients per fit, so that neither the DL network nor the stack used the labels of the scored patient (Supplementary Table S6). The stack scored on the target vendor was the stack fitted on the full source vendor. The transfer gap is the signed difference of target minus source performance, with independent bootstrap resampling of source and target patients. Because the two vendors differed in device and case mix together, the gap measures their joint shift.

### Nonlinear echocardiography benchmark and rhythm-controlled congestion models

The linear echocardiographic models were a baseline of age, sex and LVEF, a backward congestion model that added LAD, SPAP, RA and LVM, and a model that further added LVESV. In the rhythm-controlled analysis we added the ECG-derived irregular-rhythm flag and the RR coefficient of variation to the three models. In the sinus-only analysis we restricted both vendors to patients classified as sinus rhythm and refitted the models on the source vendor. For the nonlinear benchmark, we trained HGB models with fixed hyperparameters on the source vendor, with learning rate 0.05, 150 iterations, 15 leaves, a minimum leaf size of 40 and an L2 penalty of 1.0. The full model used age, sex and the 20 echocardiographic measurements: LVEF, fractional shortening, stroke volume, end-diastolic and end-systolic volumes, left ventricular, right ventricular, septal and posterior wall dimensions, LAD, ascending aortic, aortic annulus and pulmonary annulus diameters, aortic, pulmonary and tricuspid peak velocities, mitral E and A velocities, SPAP and RA. The congestion model used the seven backward congestion variables. We compared both HGB models with DL on the same target patients and endpoint labels.

### Derived echocardiographic quantities

Right atrial size (RA) was the product of the two reported diameters in millimetres, given in mm^2^, and was treated as missing when either diameter fell outside 5 to 130 mm. Left ventricular mass (LVM) was computed from the end-diastolic internal diameter and the septal and posterior wall thicknesses (all in cm) by the cube formula of Devereux and colleagues, LVM = 0.8 *×* 1.04 *×* [(LVIDd + IVSd + LVPWd)^3^ *−* LVIDd^3^] + 0.6 g. Records with any measurement outside its plausible range were flagged and excluded from the analyses that used the quantity.

### Mechanism, clinical-use and reduced-lead analyses

The analyses in this section used CrossBNP, the band-limited ResNet1D-SE ensemble of nine networks. Models, thresholds and calibration maps were fitted on the source vendor, with the exception of the target-vendor networks of the matched comparison, and the target vendor was scored with 2,000 patient-cluster bootstrap replicates. Supplementary Data 1 gives the results of all four network configurations for Supplementary Tables S17–S20: cut-point discrimination, operating points, calibration and decision curves (S17), echocardiographic congestion labels, the increment over measured NT-proBNP and the NYHA trend (S18), subgroup performance (S19), and occlusion, reduced-lead and deployment results (S20). For the feature decomposition, we fitted a ridge model of 36 conventional and vectorcardiographic features in six groups (QRS–T geometry and repolarisation, depolarisation, rate and rhythm, atrial, right heart, and age and sex; Supplementary Table S16; Supplementary Note 4 for the recalibrated estimate) to the source OOF network estimate and scored it against the target ensemble estimate. Group shares came from an exact Shapley decomposition of target R^2^ over the 64 subsets of groups, taken over the gain above the intercept-only model. The intercept-only model has a negative target R^2^ because the mean estimate differs between vendors (*−*0.17 and *−*0.21 for the network estimate), so we also report shares after centring on the target mean (38% to 42% for the QRS–T geometry and repolarisation group; Supplementary Table S33). The increment of the network over the features, and of the features over the network, compared ridge models of the features, of the network estimate and of both, fitted on the source vendor to measured log NT-proBNP. For the echocardiographic analyses, partial Spearman correlations adjusted for age and sex related the estimate and measured NT-proBNP to 12 measurements. A commonality analysis partitioned the target R^2^ of linear models of log NT-proBNP with three predictor blocks, the network estimate, filling measurements (LAD, SPAP, tricuspid regurgitation velocity, RA, LVM, mitral E velocity and E/A ratio) and systolic measurements (LVEF, LVESV, end-diastolic volume, fractional shortening and stroke volume), after centring the residuals on the target mean.

For occlusion, the P wave and PR segment, the QRS complex and the ST–T segment of the beats were taken from the record’s delineated median beat. Fixed windows around the R peaks replaced them when delineation failed (6.1% to 8.8% of target recordings, mostly outside sinus rhythm), and beats beyond the first and last detected R peaks were extrapolated with the median RR interval. The windows were replaced, in the 12 leads, by straight lines joining their edge samples. The controls shifted the windows of each segment by half the median RR interval, wrapping around the end of the recording (Supplementary Note 5). For the QRS complex this placed 67% of the control samples in the TP interval, whereas the longer windows of the P wave and ST–T segment can reach other segments. Test-time occlusion was applied to the target recordings of retrained baseline networks, and for remove-and-retrain the same occlusion was applied to the source and target recordings before training. The losses of these networks and of the reduced-lead networks are relative to the main-configuration network trained on the same data with the same settings. Training variability was taken from the seeds of the main configuration and from two trainings of a training variant. Reduced-lead networks had one or six input channels and were otherwise trained identically. Holm correction was applied per direction across 55 test-time and 25 remove-and-retrain contrasts.

For clinical use, NT-proBNP cut-points of 125 and 300 pg/mL[2] and, in preserved ejection fraction and sinus rhythm, 220 pg/mL[4] were scored by AUROC, with censored values assigned by their assay limit. Operating points were set on source OOF estimates for 90% and 95% sensitivity and applied unchanged to the target vendor. Decision curves compared net benefit with that of the standard ECG model and of treating the whole cohort[42], with probabilities from a logistic map fitted on the source vendor, over threshold probabilities of 0.05 to 0.60. We report the range in which the paired 95% CIs of both net-benefit differences lay above zero in both directions. Echocardiographic congestion was defined as SPAP of at least 35 or 40 mmHg or tricuspid regurgitation velocity above 2.8 m/s[43], LAD above 40 mm in men or 38 mm in women[44] and mitral E/A ratio of at least 2[45]. A composite backward congestion label combined three components: SPAP of at least 35 mmHg, LAD above the sex-specific limit, and right atrial area above the 90th percentile of the source vendor’s patients of the same sex. It was positive when at least two components were present, negative when fewer than two could be present even with every missing component counted as present, and missing otherwise. Incremental value over measured NT-proBNP compared logistic models of age, sex and log NT-proBNP, with assay-limit values and censoring indicators, with and without the network estimates of NT-proBNP, SPAP and LAD, by the paired AUROC difference as the primary measure, with continuous net reclassification and integrated discrimination improvement as descriptive measures[46]. The trend of the estimate across NYHA classes was tested with the Jonckheere–Terpstra test[47]. For the NYHA increment, a histogram-based gradient boosting model of age, sex and 20 echocardiographic measurements was fitted in nested folds within the evaluated vendor, and a logistic combiner took the logit of its probability alone or together with the logit of the ECG probability (Supplementary Table S27). Calibration was summarised by the slope and the mean difference between estimate and measured value[36].

### Label-free operating-point migration

The method of expected sensitivity uses only the scores of the target patients. On the source vendor, the OOF scores were mapped by isotonic regression[48] to the probability that NT-proBNP is at least the cut-point, with the target sensitivity given as the goal. On the target vendor, the same map converted each unlabelled score to a probability, and the expected sensitivity of a threshold was the sum of these probabilities above the threshold divided by their sum over all patients. We set the threshold at the largest value whose expected sensitivity met the goal. The method assumes that a given score carries the same probability of a raised NT-proBNP on both vendors, and the measured sensitivity in the scoring set tests this assumption. For each direction and each cut-point (125 and 300 pg/mL), a fixed hash of the patient cluster identifier assigned 20% of the target patients (2,033 for G*→*M and 2,065 for M*→*G) to an adaptation set whose scores, without labels, were used to set the threshold. The outcome of the adaptation set was not read. The remaining patients (8,404 and 8,426) formed a scoring set that supplied the measured sensitivity and specificity, and the CI came from 10,000 bootstrap replicates, each of which resampled the source patients, the adaptation set and the scoring set and set the threshold again. The comparison was the source threshold applied unchanged, labelled direct transfer. Platt scaling replaced the isotonic map in one control, and two further variants estimated the threshold from the unlabelled scores of the adaptation and scoring sets together. The five alternative routes were a source threshold from a binomial lower bound, a mixture-shift correction, two prior-shift corrections (black-box shift estimation with a source quantile rule and with a fixed 0.5 rule) and quantile mapping of target to source scores. All routes and both network scales (three and nine target networks) are in Supplementary Table S28. For each cell of the primary route we also report, with the same bootstrap, three quantities: the patients per 1,000 in the scoring set who fell below the threshold (ruled out), the patients per 1,000 scored patients who had NT-proBNP at or above the cut-point and fell below the threshold (missed) and the negative predictive value. All scored patients form the denominator of the first two.

### Same-patient analyses

For the 216 patients of the paired set, the networks trained on one vendor, one ensemble of nine, predicted both records, and we took the difference of the estimate between the vendor-M and the vendor-G record. We related it to the difference of measured log NT-proBNP in the 193 patients with exact values on both records. The measures were the Spearman correlation, the least-squares slope of the change in estimate on the change in measured value, the difference in mean absolute error between the predicted change and a prediction of zero change, and the mean residual difference (predicted minus measured change), overall and in pairs whose measured change was at least or below 0.3 log10 units (twofold). The offset in patients with stable NT-proBNP was the mean difference between the estimates of the vendor-M and vendor-G records in the 39 patients whose measured change was at most 0.1 log10 units. Agreement of the estimate between the two records used the intraclass correlation coefficient for absolute agreement[49] and Bland–Altman limits. Repeat examinations on one vendor were the patients with at least two eligible records on the target vendor of the model, excluding patients with a curation record. For each we took the two records with the lowest archive numbers, which fixes the sign of the change but not the order in time, and required exact NT-proBNP on both (371 vendor-M patients for the G*→*M networks and 381 vendor-G patients for the M*→*G networks). In the cross-vendor analysis, four patients had a curation record. Leaving them out, or resampling union clusters instead of patients, did not change the interpretation (Supplementary Table S29). Pairs and repeats did not overlap the source patients of the corresponding direction. Heart rate differed by a mean of +3.0 beats per minute between the vendor-M and the vendor-G record. Supplementary Table S15 lists the agreement of the VCG features and of the VCG-feature log NT-proBNP prediction, as ICC(A,1) and the mean vendor-M minus vendor-G difference, and the agreement of the network estimates.

### Matched comparison with target-vendor networks, case-mix weighting and AdaBN

The matched comparison used the same number of networks, three, on both sides: the cross-vendor networks of the three seeds with the fold offset zero, and the target-vendor out-of-fold networks of the same seeds, each fitted on about two thirds of the patients of its vendor. The bootstrap resampled patient clusters 10,000 times with the seed 20261210. The AdaBN variants replaced the batch-normalisation running statistics of the shallow layers or of all layers with those of unlabelled target recordings (the adaptation set of 20% of the target patients) and left all weights unchanged[35].

We repeated the matched comparison (Supplementary Table S31, fold offset 0) with weighted target patients with exact NT-proBNP. The weights made the joint distribution of one covariate set match that of the eligible source-vendor patients: (i) age group (under 50, 50 to 64, 65 to 74 and 75 years or older) and sex, (ii) 32 ECG-observable features through a logistic density ratio of source against target patients, (iii) ECG rhythm class and heart-rate quartile, or (iv) measured log NT-proBNP (eight bins at the quantiles of the source vendor) with age group and sex. Weights, the ratio of the source to the target share of each cell, were capped at 10 in the primary analysis (none hit the cap) and at 5 and 20 as variants. They were re-estimated in each of 10,000 bootstrap replicates of target and source patients, 1,000 for the density ratio, which was refitted each time. The source cut-points were held fixed. For each weighting we report the difference in R^2^ between cross-vendor and target-vendor networks and its exact split into the squared correlation, a mean-bias penalty and a slope penalty. We also report the difference after an affine recalibration of both network types, fitted on the target patients by five-fold cross-fitting, and the weighted Spearman correlation and AUROC at 300 pg/mL. The same split applied to the adapted networks gave Supplementary Table S22b.

### Software

Networks were trained with Python 3.13, PyTorch 2.14.1 and scikit-learn 1.6.1. Scoring, bootstrap inference and the analyses of stored predictions used Python 3.14 with scikit-learn 1.9.1. The full versions of both environments are listed with the code.

### Vendor-fingerprint probe and statistical inference

A hash of the patient cluster identifier assigned 20% of patients to a held-out probe set of 4,098 representatives from both vendors, excluding curation records. Vendor classifiers were trained on the remaining 16,878 patients of both vendors with the vendor as the label and scored on the probe set, so that no probe patient contributed to training. The DL classifiers used the same architectures, inputs (raw or band-limited) and preprocessing as the estimator, without demographic covariates. Linear classifiers used the three hardware features, a case-mix model of 10 variables (age, sex, LVEF, LAD, SPAP, RA, LVM, LVESV, NT-proBNP at its reported value or assay limit and NYHA class), and the case-mix model plus 52 waveform features, comprising the standard measurements, QT interval, Cornell product and transverse axis, Kors and inverse Dower geometry, right-heart and rhythm features, gated and ungated atrial measures and the rhythm flags (Supplementary Table S13).

We report R^2^ for continuous endpoints and AUROC for NYHA class III–IV and vendor identity. Intervals for the networks, stacks, HGB models, VCG-feature comparisons and rhythm-controlled models are percentile 95% CIs from 10,000 patient-cluster bootstrap replicates of fixed predictions, with paired resampling for model contrasts. Intervals in the text are 95%. The unadjusted linear echocardiographic increments (Supplementary Table S10) and the VCG-feature increment of the linear vendor probe (Supplementary Table S13) used 1,000 replicates. The first Holm family comprised 60 comparisons of the VCG-feature model against the standard ECG, the age–sex model and the ungated model across five endpoints, two directions and two strata (Supplementary Table S3). Its *P* values came from 10,000 within-patient prediction swaps per test and were Holm-adjusted across the family[50], and a centred paired bootstrap gave the same 39 significant tests. DL, stack and band-limiting contrasts formed a second Holm family of 400 contrasts (Supplementary Tables S7 and S8) with centred paired bootstrap *P* values, and the two band-limited-minus-raw contrasts of the DL vendor probe formed a third family of two. The comparisons of DL with the HGB models (Supplementary Tables S11 and S12) and the grey-zone sensitivity analysis (Supplementary Table S9) used paired 95% CIs outside these families. The supplementary analyses (Supplementary Tables S21–S31, summarised in Supplementary Table S21a) used 10,000 patient-cluster replicates with the seed 20261210, with the exceptions noted in the tables. The density-ratio row of Supplementary Table S32 used 1,000 replicates.

A large language model was used to review analysis code and to polish the language of the manuscript; the authors take full responsibility for the content.

## Data availability

The ZZU-ZUA Multi-modal Cardiac Database analysed in this study, including the official table of repeated patients, is openly available from Figshare under a CC BY 4.0 licence at https://doi.org/10.6084/m9.figshare.33099560[31].

## Code availability

The code for all analyses and figures will be made publicly available upon journal publication.

## Acknowledgements

We thank the investigators of The First Affiliated Hospital of Zhengzhou University and Zhengzhou University of Aeronautics for making the ZZU-ZUA Multi-modal Cardiac Database openly available. This work was supported by the Scientific Research Initiation Grant of Shantou University (NTF24003T), the Guangdong Basic and Applied Basic Research Foundation (2025A1515012149 and 2025A1515010808) and the 2025 Guangdong Provincial Education Science Program (Higher Education Special Fund) (2025GXJK0693) and the Research Capacity Enhancement Project of Key Construction Discipline in Guangdong Province (2025ZDJS122). The funders had no role in study design, data collection and analysis, decision to publish or preparation of the manuscript.

## Author contributions

H.C. conceived the study, designed the methods, wrote the software, validated and performed the analysis, curated the data, prepared the visualisations and wrote the original draft. Y.Z. validated the analysis and reviewed and edited the manuscript. C.H. and Z.W. validated the analysis and reviewed and edited the manuscript. X.Z. interpreted the data, acquired funding and reviewed and edited the manuscript. S.H. supervised the work, acquired funding and reviewed and edited the manuscript. T.X. supervised and administered the project, provided resources, acquired funding and reviewed and edited the manuscript. The authors read and approved the final manuscript.

## Competing interests

The authors declare no competing interests.

## Ethics declarations

This study is a secondary analysis of de-identified data. The First Affiliated Hospital of Zhengzhou University and Zhengzhou University of Aeronautics collected the examinations between January 2018 and December 2025 and released them under a CC BY 4.0 licence, with patient numbers and examination dates removed and the modalities of a record acquired within 5 days of one another. The analysis used only the released records and involved no contact with patients. Ethical approval and informed consent were not required for this secondary analysis of publicly available, de-identified data.

## Notes

### Competing Interest Statement

The authors have declared no competing interest.

### Author Declarations

This retrospective study used only the ZZU-ZUA Multi-modal Cardiac Database, which was openly available to the public before the study began. It was released by The First Affiliated Hospital of Zhengzhou University and Zhengzhou University of Aeronautics on Figshare under a CC BY 4.0 licence (https://doi.org/10.6084/m9.figshare.33099560), with patient numbers and examination dates removed. The analysis used only the released de-identified records and involved no contact with patients.

## References

[1] Heidenreich, P. A. et al. 2022 AHA/ACC/HFSA Guideline for the Management of Heart Failure: A Report of the American College of Cardiology/American Heart Association Joint Committee on Clinical Practice Guidelines. Circulation 145, e895–e1032 (2022). 10.1161/cir.0000000000001063

[2] McDonagh, T. A. et al. 2021 ESC Guidelines for the diagnosis and treatment of acute and chronic heart failure. Eur. Heart J. 42, 3599–3726 (2021). 10.1093/eurheartj/ehab368

[3] Januzzi, J. L. et al. NT-proBNP testing for diagnosis and short-term prognosis in acute destabilized heart failure: an international pooled analysis of 1256 patients: the International Collaborative of NT-proBNP Study. Eur. Heart J. 27, 330–337 (2006). 10.1093/eurheartj/ehi631

[4] Pieske, B. et al. How to diagnose heart failure with preserved ejection fraction: the HFA-PEFF diagnostic algorithm: a consensus recommendation from the Heart Failure Association (HFA) of the European Society of Cardiology (ESC). Eur. Heart J. 40, 3297–3317 (2019). 10.1093/eurheartj/ehz641

[5] Reddy, Y. N. V., Carter, R. E., Obokata, M., Redfield, M. M. & Borlaug, B. A. A Simple, Evidence-Based Approach to Help Guide Diagnosis of Heart Failure With Preserved Ejection Fraction. Circulation 138, 861–870 (2018). 10.1161/circulationaha.118.034646

[6] Borlaug, B. A., Sharma, K., Shah, S. J. & Ho, J. E. Heart Failure With Preserved Ejection Fraction: JACC Scientific Statement. J. Am. Coll. Cardiol. 81, 1810–1834 (2023). 10.1016/j.jacc.2023.01.049

[7] Attia, Z. I. et al. Screening for cardiac contractile dysfunction using an artificial intelligence-enabled electrocardiogram. Nat. Med. 25, 70–74 (2019). 10.1038/s41591-018-0240-2

[8] Yao, X. et al. Artificial intelligence-enabled electrocardiograms for identification of patients with low ejection fraction: a pragmatic, randomized clinical trial. Nat. Med. 27, 815–819 (2021). 10.1038/s41591-021-01335-4

[9] Lee, E. et al. Artificial intelligence-enabled ECG for left ventricular diastolic function and filling pressure. *npj Digit*. Med. 7, 4 (2024). 10.1038/s41746-023-00993-7

[10] DuBrock, H. M. et al. An electrocardiogram-based AI algorithm for early detection of pulmonary hypertension. Eur. Respir. J. 64, 2400192 (2024). 10.1183/13993003.00192-2024

[11] Dhingra, L. S. et al. Heart failure risk stratification using artificial intelligence applied to electrocardiogram images: a multinational study. Eur. Heart J. 46, 1044–1053 (2025). 10.1093/eurheartj/ehae914

[12] Sau, A. et al. Artificial intelligence-enabled electrocardiogram for mortality and cardiovascular risk estimation: a model development and validation study. *Lancet Digit*. Health 6, e791–e802 (2024). 10.1016/s2589-7500(24)00172-9

[13] Neyazi, M. et al. Deep learning-based NT-proBNP prediction from the ECG for risk assessment in the community. Clin. Chem. Lab. Med. 62, 740–752 (2024). 10.1515/cclm-2023-0743

[14] Indolfi, C. et al. Development and External Validation of an AI-ECG Algorithm for Estimating Elevated Serum NT-proBNP Levels. *Eur. Heart J. Qual. Care Clin. Outcomes*, qcag128 (2026). 10.1093/ehjqcco/qcag128

[15] Ribeiro, A. H. et al. Automatic diagnosis of the 12-lead ECG using a deep neural network. Nat. Commun. 11, 1760 (2020). 10.1038/s41467-020-15432-4

[16] Wagner, P. et al. PTB-XL, a large publicly available electrocardiography dataset. Sci. Data 7, 154 (2020). 10.1038/s41597-020-0495-6

[17] Strodthoff, N., Wagner, P., Schaeffter, T. & Samek, W. Deep Learning for ECG Analysis: Benchmarks and Insights from PTB-XL. IEEE J. Biomed. Health Inform. 25, 1519–1528 (2021). 10.1109/jbhi.2020.3022989

[18] Kors, J. A., van Herpen, G., Sittig, A. C. & van Bemmel, J. H. Reconstruction of the Frank vectorcardiogram from standard electrocardiographic leads: diagnostic comparison of different methods. Eur. Heart J. 11, 1083–1092 (1990). 10.1093/oxfordjournals.eurheartj.a059647

[19] Edenbrandt, L. & Pahlm, O. Vectorcardiogram synthesized from a 12-lead ECG: superiority of the inverse Dower matrix. J. Electrocardiol. 21, 361–367 (1988). 10.1016/0022-0736(88)90113-6

[20] Oehler, A., Feldman, T., Henrikson, C. A. & Tereshchenko, L. G. QRS-T angle: a review. Ann. Noninvasive Electrocardiol. 19, 534–542 (2014). 10.1111/anec.12206

[21] Waks, J. W. et al. Global Electric Heterogeneity Risk Score for Prediction of Sudden Cardiac Death in the General Population: The Atherosclerosis Risk in Communities (ARIC) and Cardiovascular Health (CHS) Studies. Circulation 133, 2222–2234 (2016). 10.1161/circulationaha.116.021306

[22] Selvaraj, S. et al. Association of the frontal QRS-T angle with adverse cardiac remodeling, impaired left and right ventricular function, and worse outcomes in heart failure with preserved ejection fraction. J. Am. Soc. Echocardiogr. 27, 74–82.e2 (2014). 10.1016/j.echo.2013.08.023

[23] Morris, J. J., Estes, E. H., Whalen, R. E., Thompson, H. K. & McIntosh, H. D. P-wave analysis in valvular heart disease. Circulation 29, 242–252 (1964). 10.1161/01.cir.29.2.242

[24] Win, T. et al. Associations of electrocardiographic P-wave characteristics with left atrial function, and diffuse left ventricular fibrosis defined by cardiac magnetic resonance: The PRIMERI Study. Heart Rhythm 12, 155–162 (2015). 10.1016/j.hrthm.2014.09.044

[25] Kligfield, P. et al. Recommendations for the standardization and interpretation of the electrocardiogram: part I: The electrocardiogram and its technology: a scientific statement from the American Heart Association Electrocardiography and Arrhythmias Committee, Council on Clinical Cardiology; the American College of Cardiology Foundation; and the Heart Rhythm Society: endorsed by the International Society for Computerized Electrocardiology. Circulation 115, 1306–1324 (2007). 10.1161/circulationaha.106.180200

[26] DeGrave, A. J., Janizek, J. D. & Lee, S. I. AI for radiographic COVID-19 detection selects shortcuts over signal. *Nat*. Mach. Intell. 3, 610–619 (2021). 10.1038/s42256-021-00338-7

[27] Geirhos, R. et al. Shortcut learning in deep neural networks. *Nat*. Mach. Intell. 2, 665–673 (2020). 10.1038/s42256-020-00257-z

[28] Gichoya, J. W. et al. AI recognition of patient race in medical imaging: a modelling study. *Lancet Digit*. Health 4, e406–e414 (2022). 10.1016/s2589-7500(22)00063-2

[29] Ong Ly, C., et al. Shortcut learning in medical AI hinders generalization: method for estimating AI model generalization without external data. *npj Digit*. Med. 7, 124 (2024). 10.1038/s41746-024-01118-4

[30] Lin, C. et al. Bridging the gap from clinical to home ECG: quantifying and overcoming accuracy loss in AI-enabled single-lead ECG models. *npj Digit*. Med. 9, 510 (2026). 10.1038/s41746-026-02919-5

[31] Wang, H. et al. A Heterogeneous Multimodal Cardiac Database Integrating electrocardiogram, NT-proBNP, and Echocardiography. Figshare version 4 (MD5 13fc0a9049bc1f385077d7ebf3ce3577) 10.6084/m9.figshare.33099560 (2026).

[32] He, K., Zhang, X., Ren, S. & Sun, J. Deep Residual Learning for Image Recognition. In Proc. IEEE Conference on Computer Vision and Pattern Recognition (CVPR) 770–778 (2016). 10.1109/cvpr.2016.90

[33] Hu, J., Shen, L. & Sun, G. Squeeze-and-Excitation Networks. In Proc. IEEE/CVF Conference on Computer Vision and Pattern Recognition 7132–7141 (2018). 10.1109/cvpr.2018.00745

[34] Ismail Fawaz, H., et al. InceptionTime: Finding AlexNet for time series classification. Data Min. Knowl. Discov. 34, 1936–1962 (2020). 10.1007/s10618-020-00710-y

[35] Li, Y., Wang, N., Shi, J., Hou, X. & Liu, J. Adaptive batch normalization for practical domain adaptation. Pattern Recognit. 80, 109–117 (2018). 10.1016/j.patcog.2018.03.005

[36] Van Calster, B. et al. Calibration: the Achilles heel of predictive analytics. BMC Med. 17, 230 (2019). 10.1186/s12916-019-1466-7

[37] Tan, J. et al. A pediatric ECG database with disease diagnosis covering 11643 children. Sci. Data 12, 867 (2025). 10.1038/s41597-025-05225-z

[38] Tan, J. et al. A publicly available dataset of 12-lead electrocardiogram critical values that covers 20,126 records. Sci. Data 13, 1798 (2026). 10.1038/s41597-026-08108-z

[39] Collins, G. S. et al. TRIPOD+AI statement: updated guidance for reporting clinical prediction models that use regression or machine learning methods. BMJ 385, e078378 (2024). 10.1136/bmj-2023-078378

[40] Tobin, J. Estimation of Relationships for Limited Dependent Variables. Econometrica 26, 24–36 (1958). 10.2307/1907382

[41] Devereux, R. B. et al. Echocardiographic assessment of left ventricular hypertrophy: comparison to necropsy findings. Am. J. Cardiol. 57, 450–458 (1986). 10.1016/0002-9149(86)90771-x

[42] Vickers, A. J. & Elkin, E. B. Decision curve analysis: a novel method for evaluating prediction models. Med. Decis. Making 26, 565–574 (2006). 10.1177/0272989X06295361

[43] Humbert, M. et al. 2022 ESC/ERS Guidelines for the diagnosis and treatment of pulmonary hypertension. Eur. Heart J. 43, 3618–3731 (2022). 10.1093/eurheartj/ehac237

[44] Lang, R. M. et al. Recommendations for cardiac chamber quantification by echocardiography in adults: an update from the American Society of Echocardiography and the European Association of Cardiovascular Imaging. J. Am. Soc. Echocardiogr. 28, 1–39.e14 (2015). 10.1016/j.echo.2014.10.003

[45] Nagueh, S. F. et al. Recommendations for the evaluation of left ventricular diastolic function by echocardiography: an update from the American Society of Echocardiography and the European Association of Cardiovascular Imaging. J. Am. Soc. Echocardiogr. 29, 277–314 (2016). 10.1016/j.echo.2016.01.011

[46] Pencina, M. J., D’Agostino Sr, R. B., D’Agostino Jr, R. B. & Vasan, R. S. Evaluating the added predictive ability of a new marker: from area under the ROC curve to reclassification and beyond. Stat. Med. 27, 157–172 (2008). 10.1002/sim.2929

[47] Jonckheere, A. R. A distribution-free k-sample test against ordered alternatives. Biometrika 41, 133–145 (1954). 10.1093/biomet/41.1-2.133

[48] Zadrozny, B. & Elkan, C. Transforming classifier scores into accurate multiclass probability estimates. In Proc. 8th ACM SIGKDD International Conference on Knowledge Discovery and Data Mining 694–699 (2002). 10.1145/775047.775151

[49] McGraw, K. O. & Wong, S. P. Forming inferences about some intraclass correlation coefficients. Psychol. Methods 1, 30–46 (1996). 10.1037/1082-989x.1.1.30

[50] Holm, S. A Simple Sequentially Rejective Multiple Test Procedure. Scand. J. Stat. 6, 65–70 (1979). https://www.jstor.org/stable/4615733

