## Supplementary Information for "ECGs reveal their vendor, yet a frozen model with label-free thresholds estimates NT-proBNP across vendors"

### Supplementary Notes

#### Supplementary Note 1. Vectorcardiographic features, stacking and grey-zone sensitivity

Within the linear models, the VCG-feature model outperformed the standard ECG in 19 of 20 comparisons after Holm correction across 60 tests (Supplementary Fig. S1a and Supplementary Table S3). The gains covered the five endpoints and both directions. The remaining comparison was LVEF in G→M preserved ejection fraction, where the subgroup definition restricts the LVEF range. The advantage of the VCG-feature model over the standard ECG did not depend on the rhythm gate (Supplementary Table S3).

Stacking the DL prediction with the VCG features improved on the VCG-feature model in 80 of 80 comparisons and improved on DL alone mainly for LAD in M→G (Supplementary Fig. S1b). In that direction, the stack raised LAD $R^2$ over the networks in both strata, by up to +0.039. Of the 80 stack-versus-DL contrasts, 10 were significant gains after Holm correction: 8 for LAD in M→G, one for LAD in G→M (raw InceptionTime1D, overall, +0.020) and one for LVEF in G→M (raw ResNet1D-SE, overall, +0.019). The G→M LAD gains were otherwise smaller, and 1 of 8 was significant. The stack fell significantly below DL in 15 contrasts, 7 for SPAP in G→M, 6 for log NT-proBNP in M→G and 2 for LVEF in M→G (Supplementary Table S7).

The DL advantage held after removal of possible cross-vendor repeat patients. We excluded target patients whose cluster contained a grey-zone record, a record with a counterpart on the other vendor of matching sex, age and anatomy and intermediate QRS similarity. The exclusion retained 31% to 51% of the test sets and shifted their case mix. The networks still outperformed the VCG-feature model with CIs above zero in 72 of 80 comparisons, including 16 of 16 for log NT-proBNP, 16 of 16 for SPAP and 16 of 16 for NYHA class III–IV (Supplementary Fig. S1c and Supplementary Table S9). The 8 remaining comparisons concerned LAD. On the squared-error scale, which does not depend on how widely the outcome varies, the networks kept a lower error than the VCG-feature model in the retained patients in 19 of 20 endpoint and split combinations, the remaining one again LAD.

#### Supplementary Note 2. Backward congestion measurements explain NT-proBNP in preserved ejection fraction

We examined which echocardiographic measurements carry NT-proBNP information in preserved ejection fraction. Among these patients, a model of age, sex and LVEF explained no variance in log NT-proBNP on the target vendor, with $R^2$ below zero in both directions. Adding LAD, SPAP, right atrial area (RA) and left ventricular mass (LVM) raised $R^2$ to 0.20 (G→M) and 0.19 (M→G; Supplementary Fig. S2a). Left ventricular end-systolic volume (LVESV) added nothing further, so the increment came from the backward congestion axis of the four measurements and not from a second, forward axis. Atrial fibrillation enlarges the left atrium and raises NT-proBNP, so we repeated the analysis with ECG-derived rhythm indicators. The increment persisted after adjustment for the irregular-rhythm flag and the RR coefficient of variation and within ECG-classified sinus rhythm, by at least +0.220 $R^2$ across the two analyses and both directions. The axis also improved discrimination of NYHA class III–IV under both rhythm controls and in the overall cohort (Supplementary Table S10). Adjusted for age and sex, the network estimate and measured NT-proBNP correlated with all 12 echocardiographic measurements in the same direction (Fig. 3f of the main text).

#### Supplementary Note 3. Irregular rhythm: error at matched NT-proBNP

The two rhythm groups differ in their NT-proBNP: the variance of measured log10 NT-proBNP was 0.31 in irregular and 0.73 in sinus rhythm for G→M (0.44 and 0.65 for M→G). We therefore compared the mean absolute error of the irregular group with that of sinus-rhythm patients reweighted to the irregular group's distribution of measured NT-proBNP (ten bins, nine with support for G→M and ten for M→G; coverage 1.00; effective sample size of the weighted sinus group 5,034 and 4,223). The difference was −0.044 (95% CI −0.078 to −0.010) for G→M and −0.034 (−0.069 to +0.000) for M→G (Supplementary Table S30, Panel 2), so at a given NT-proBNP the error in irregular rhythm was no larger than in sinus rhythm.

Within the irregular group (Supplementary Tables S26 and S30, Panel 1), the G→M estimate ranked patients with an AUROC of 0.76 for NT-proBNP of at least 300 pg/mL and a Spearman correlation of 0.46 (457 patients), against 0.88 and 0.74 in sinus rhythm; with the narrower range of NT-proBNP in this group its within-group $R^2$ was −0.07 (95% CI −0.24 to +0.07) and its calibration slope 0.50. For M→G (320 patients) the within-group $R^2$ was 0.39 and the slope 0.93, and the error was 0.137 below that of assigning every patient the source-vendor median of the group (−0.185 to −0.093).

A nearest-neighbour match on the measured NT-proBNP, with ties assigned to the smaller record number, gave the same picture. The error of the irregular group minus that of its matched sinus-rhythm patients was −0.027 (95% CI −0.070 to +0.033) for G→M and −0.029 (−0.086 to +0.021) for M→G (Supplementary Table S30, Panel 3). The irregular-rhythm group is ECG-derived (RR-interval variability without P waves). Retraining with irregular rhythm weighted is in Supplementary Table S24.

#### Supplementary Note 4. Two definitions of the network estimate in the mechanism analyses

The feature decomposition and the increment analyses (Supplementary Table S16) pass the network estimate through a ridge regression fitted on the source out-of-fold estimates, a one-feature recalibration, before it is compared with the 36 conventional features or combined with them. The target $R^2$ of the recalibrated estimate for log NT-proBNP of CrossBNP (the band-limited ResNet1D-SE ensemble) is therefore 0.522 (G→M) and 0.548 (M→G), against 0.514 and 0.545 for the uncalibrated ensemble in Supplementary Table S2. The two sets of numbers answer different questions and are not combined in the text. The mechanism models also differ from the VCG-feature baseline of Supplementary Tables S2 and S4: the former use 36 conventional features without rhythm gating and exclude patients with a curation record, and the latter uses 40 gated inputs and includes them (Supplementary Table S1).

#### Supplementary Note 5. Mechanism analyses

Supplementary Table S33 gives their results as shown in the main text. The shifted control windows keep the length of the occluded segment and move it by half the median RR interval, wrapping around the end of the recording. Their cost was above that of the ST–T occlusion itself, so the occlusion results show which segments the networks use. The Shapley shares are given over the gain above the intercept-only model, which has a negative target $R^2$ because the mean estimate differs between the vendors, and after centring on the target mean.

#### Supplementary Note 6. Case mix and the comparison of network types

Weighting the target patients by age and sex, by ECG rhythm class and heart rate, or by ECG-observable features left the cost of moving between the two cohorts in place (Supplementary Table S32). The $R^2$ difference of cross-vendor against target-vendor networks was −0.039, −0.038 and −0.039 in G→M (unweighted −0.041) and −0.011, −0.010 and −0.005 in M→G (unweighted −0.013; the interval of the ECG-feature row includes zero). The difference in squared correlation, the $R^2$ that a linear recalibration on the same patients can reach, was −0.026 to −0.027 in G→M in these rows against −0.027 unweighted, and the weighted Spearman and AUROC differences stayed negative in both directions. Recalibrating both network types on the target patients raised the unweighted G→M difference from −0.0412 to −0.0270 and the M→G difference from −0.0129 to −0.0094, 34% and 27% of the original difference.

Weighting by measured NT-proBNP gave +0.013 in G→M and +0.033 in M→G. This weighting conditions on the outcome. It moves the mean measured value of the target patients toward that of the source vendor, and the target-vendor networks, whose estimates follow the measured values only in part, then carry a larger mean-bias penalty than the cross-vendor networks (difference in penalty −0.024 and −0.030). The squared-correlation difference in these rows was −0.010 (95% CI −0.017 to −0.002) in G→M and +0.005 (−0.003 to +0.013) in M→G, and the weighted Spearman and AUROC differences were close to zero (−0.001 and −0.002 in G→M, −0.002 and −0.003 in M→G). The comparison of the two network types therefore depends on the outcome mix of the evaluation cohort. The components in Supplementary Tables S22b and S32 describe how $R^2$ is built from correlation, mean bias and slope.

### Supplementary Tables

**Supplementary Table S1.** Model inputs.

| Model | Inputs | Fitting |
|---|---|---|
| Standard ECG | Age, sex and 6 conventional measurements: heart rate, QRS duration, Fridericia-corrected QT, frontal axis, Sokolow–Lyon and Cornell voltages | Ridge or logistic regression, source vendor |
| VCG-feature model | Standard model plus 7 Kors-derived ventricular geometry features, 7 right-heart features, rhythm features, rhythm-gated P-wave and fibrillatory features, RR coefficient of variation and sample entropy within irregular rhythm, three rhythm class flags, sex-adjusted Cornell product and transverse axis (40 inputs) | Ridge or logistic regression, source vendor |
| Ungated comparison | VCG-feature inputs with the P-wave and fibrillatory measures entered without the rhythm gate, without the irregular-rhythm RR copies and the flags (35 inputs) | Ridge or logistic regression, source vendor |
| Hardware negative control | 3 spectral features of the unfiltered signal | Ridge or logistic regression, source vendor |
| Echocardiography, baseline | Age, sex, LVEF | Ridge or logistic regression, source vendor |
| Echocardiography, backward congestion | Baseline plus LAD, SPAP, RA and LVM | Ridge or logistic regression, source vendor |
| Echocardiography, congestion plus LVESV | Congestion model plus LVESV | Ridge or logistic regression, source vendor |
| HGB echocardiography | Age, sex and 20 echocardiographic measurements | Histogram-based gradient boosting, fixed hyperparameters |
| HGB congestion | Age, sex, LVEF, LAD, SPAP, RA, LVM | Histogram-based gradient boosting, fixed hyperparameters |
| Deep learning | 12 × 5,000 waveform (raw or band-limited), age, sex | ResNet1D-SE or InceptionTime1D, 3 source folds, 3 seeds |
| Stack | VCG-feature inputs plus the DL prediction for the endpoint | Ridge or logistic regression on source OOF predictions, penalty by source cross-validation, one fit per seed |
| Stack, source reference | VCG-feature inputs plus the DL OOF prediction | 3-way cross-fitting inside the outer folds, ridge $\alpha = 10$ or logistic C = 0.1 |
| Vendor probe, case mix | 10 variables: age, sex, LVEF, LAD, SPAP, RA, LVM, LVESV, NT-proBNP (reported value or assay limit), NYHA class | Logistic regression, probe training set |
| Vendor probe, case mix plus VCG features | Case mix plus 52 waveform features: standard measurements, QT interval, Cornell product, transverse axis, Kors and inverse Dower geometry, right-heart and rhythm features, gated and ungated atrial measures, rhythm class flags | Logistic regression, probe training set |
| Vendor probe, DL | 12 × 5,000 waveform (raw or band-limited) | ResNet1D-SE or InceptionTime1D, 3 seeds |

LAD, left atrial diameter; LVM, left ventricular mass; LVESV, left ventricular end-systolic volume; OOF, out-of-fold; RA, right atrial area ($mm^2$); SPAP, pulmonary artery systolic pressure.

**Supplementary Table S2.** Cross-vendor performance of the three-seed ensembles.

| Endpoint and model | G→M overall | G→M preserved EF | M→G overall | M→G preserved EF |
|---|---|---|---|---|
| **log NT-proBNP** | | | | |
| Standard ECG | 0.166 [0.148, 0.183] | 0.076 [0.056, 0.095] | 0.163 [0.144, 0.181] | 0.067 [0.043, 0.089] |
| VCG-feature model | 0.297 [0.276, 0.316] | 0.180 [0.157, 0.201] | 0.302 [0.283, 0.320] | 0.181 [0.158, 0.204] |
| ResNet1D-SE, raw | 0.526 [0.511, 0.539] (0.512–0.521) | 0.410 [0.390, 0.429] (0.374–0.412) | 0.519 [0.505, 0.532] (0.502–0.519) | 0.401 [0.382, 0.419] (0.352–0.412) |
| ResNet1D-SE, band-limited | 0.514 [0.499, 0.529] (0.500–0.511) | 0.425 [0.406, 0.443] (0.409–0.421) | 0.545 [0.532, 0.558] (0.532–0.539) | 0.436 [0.418, 0.453] (0.415–0.433) |
| InceptionTime1D, raw | 0.508 [0.494, 0.522] (0.472–0.521) | 0.416 [0.396, 0.435] (0.384–0.415) | 0.523 [0.510, 0.535] (0.502–0.526) | 0.407 [0.389, 0.424] (0.383–0.409) |
| InceptionTime1D, band-limited | 0.518 [0.503, 0.532] (0.504–0.509) | 0.416 [0.398, 0.433] (0.394–0.416) | 0.536 [0.523, 0.548] (0.501–0.541) | 0.423 [0.406, 0.439] (0.393–0.433) |
| Stack, ResNet1D-SE raw | 0.522 [0.508, 0.536] (0.509–0.521) | 0.404 [0.385, 0.422] (0.389–0.404) | 0.510 [0.496, 0.524] (0.500–0.510) | 0.390 [0.372, 0.408] (0.374–0.397) |
| Stack, ResNet1D-SE band-limited | 0.518 [0.504, 0.533] (0.505–0.519) | 0.421 [0.403, 0.438] (0.410–0.419) | 0.537 [0.524, 0.550] (0.529–0.536) | 0.424 [0.406, 0.442] (0.413–0.426) |
| Stack, InceptionTime1D raw | 0.508 [0.493, 0.522] (0.491–0.514) | 0.411 [0.391, 0.429] (0.386–0.414) | 0.518 [0.504, 0.531] (0.506–0.518) | 0.396 [0.377, 0.414] (0.386–0.393) |
| Stack, InceptionTime1D band-limited | 0.519 [0.505, 0.533] (0.505–0.522) | 0.404 [0.384, 0.422] (0.382–0.409) | 0.533 [0.520, 0.546] (0.521–0.534) | 0.413 [0.395, 0.430] (0.400–0.415) |
| **SPAP** | | | | |
| Standard ECG | 0.067 [0.057, 0.077] | 0.041 [0.031, 0.051] | 0.024 [−0.004, 0.049] | −0.037 [−0.080, −0.001] |
| VCG-feature model | 0.169 [0.154, 0.184] | 0.139 [0.102, 0.169] | 0.121 [0.081, 0.156] | 0.053 [−0.022, 0.116] |
| ResNet1D-SE, raw | 0.377 [0.353, 0.401] (0.360–0.372) | 0.400 [0.365, 0.433] (0.385–0.398) | 0.363 [0.326, 0.396] (0.348–0.351) | 0.328 [0.272, 0.380] (0.302–0.318) |
| ResNet1D-SE, band-limited | 0.385 [0.360, 0.408] (0.374–0.376) | 0.408 [0.372, 0.441] (0.395–0.397) | 0.377 [0.340, 0.410] (0.352–0.374) | 0.351 [0.296, 0.402] (0.324–0.345) |
| InceptionTime1D, raw | 0.380 [0.355, 0.404] (0.358–0.374) | 0.408 [0.371, 0.442] (0.376–0.407) | 0.366 [0.332, 0.398] (0.340–0.362) | 0.336 [0.280, 0.388] (0.308–0.332) |
| InceptionTime1D, band-limited | 0.388 [0.361, 0.413] (0.359–0.369) | 0.407 [0.372, 0.440] (0.391–0.401) | 0.367 [0.331, 0.401] (0.348–0.355) | 0.348 [0.292, 0.400] (0.327–0.344) |
| Stack, ResNet1D-SE raw | 0.367 [0.345, 0.388] (0.358–0.368) | 0.375 [0.343, 0.406] (0.363–0.375) | 0.356 [0.320, 0.388] (0.346–0.351) | 0.330 [0.275, 0.381] (0.317–0.321) |

| Endpoint and model | G→M overall | G→M preserved EF | M→G overall | M→G preserved EF |
|---|---|---|---|---|
| Stack, ResNet1D-SE band-limited | 0.372 [0.350, 0.394] (0.360–0.370) | 0.386 [0.352, 0.417] (0.374–0.382) | 0.370 [0.334, 0.403] (0.354–0.367) | 0.345 [0.289, 0.397] (0.325–0.349) |
| Stack, InceptionTime1D raw | 0.367 [0.345, 0.388] (0.351–0.369) | 0.384 [0.350, 0.416] (0.372–0.385) | 0.355 [0.320, 0.388] (0.347–0.354) | 0.331 [0.276, 0.382] (0.319–0.326) |
| Stack, InceptionTime1D band-limited | 0.366 [0.343, 0.387] (0.355–0.362) | 0.377 [0.343, 0.408] (0.358–0.377) | 0.360 [0.324, 0.393] (0.342–0.364) | 0.339 [0.283, 0.391] (0.323–0.341) |
| **LAD** | | | | |
| Standard ECG | 0.164 [0.150, 0.177] | 0.078 [0.064, 0.092] | 0.153 [0.137, 0.168] | 0.099 [0.086, 0.113] |
| VCG-feature model | 0.243 [0.224, 0.260] | 0.140 [0.111, 0.164] | 0.233 [0.213, 0.253] | 0.173 [0.152, 0.192] |
| ResNet1D-SE, raw | 0.305 [0.290, 0.320] (0.291–0.299) | 0.160 [0.141, 0.178] (0.143–0.157) | 0.277 [0.259, 0.295] (0.248–0.274) | 0.161 [0.144, 0.178] (0.129–0.154) |
| ResNet1D-SE, band-limited | 0.307 [0.292, 0.321] (0.292–0.300) | 0.174 [0.156, 0.191] (0.156–0.169) | 0.287 [0.268, 0.305] (0.275–0.282) | 0.181 [0.164, 0.198] (0.152–0.177) |
| InceptionTime1D, raw | 0.292 [0.277, 0.307] (0.266–0.290) | 0.168 [0.151, 0.185] (0.154–0.167) | 0.267 [0.249, 0.285] (0.241–0.270) | 0.166 [0.151, 0.181] (0.139–0.176) |
| InceptionTime1D, band-limited | 0.308 [0.293, 0.322] (0.296–0.306) | 0.166 [0.149, 0.182] (0.146–0.166) | 0.276 [0.258, 0.293] (0.244–0.275) | 0.176 [0.161, 0.192] (0.159–0.169) |
| Stack, ResNet1D-SE raw | 0.317 [0.301, 0.332] (0.312–0.317) | 0.172 [0.145, 0.196] (0.168–0.173) | 0.299 [0.280, 0.317] (0.293–0.301) | 0.200 [0.181, 0.220] (0.197–0.199) |
| Stack, ResNet1D-SE band-limited | 0.318 [0.303, 0.333] (0.311–0.317) | 0.173 [0.142, 0.199] (0.169–0.175) | 0.308 [0.289, 0.325] (0.304–0.306) | 0.209 [0.190, 0.229] (0.199–0.215) |
| Stack, InceptionTime1D raw | 0.313 [0.297, 0.328] (0.302–0.314) | 0.177 [0.149, 0.200] (0.165–0.180) | 0.297 [0.278, 0.315] (0.292–0.298) | 0.201 [0.181, 0.220] (0.195–0.204) |
| Stack, InceptionTime1D band-limited | 0.318 [0.302, 0.333] (0.310–0.321) | 0.177 [0.152, 0.199] (0.171–0.178) | 0.301 [0.282, 0.319] (0.292–0.302) | 0.205 [0.185, 0.224] (0.199–0.206) |
| **LVEF** | | | | |
| Standard ECG | 0.299 [0.282, 0.315] | 0.038 [0.028, 0.049] | 0.275 [0.254, 0.294] | 0.038 [0.029, 0.047] |
| VCG-feature model | 0.387 [0.360, 0.408] | −0.004 [−0.082, 0.054] | 0.376 [0.355, 0.395] | 0.072 [0.060, 0.083] |
| ResNet1D-SE, raw | 0.558 [0.539, 0.576] (0.534–0.568) | 0.127 [0.108, 0.146] (0.110–0.122) | 0.566 [0.549, 0.581] (0.555–0.562) | 0.117 [0.104, 0.129] (0.104–0.114) |
| ResNet1D-SE, band-limited | 0.571 [0.554, 0.588] (0.558–0.565) | 0.131 [0.114, 0.147] (0.102–0.120) | 0.576 [0.559, 0.591] (0.547–0.573) | 0.125 [0.110, 0.138] (0.110–0.117) |
| InceptionTime1D, raw | 0.563 [0.545, 0.580] (0.541–0.564) | 0.127 [0.107, 0.145] (0.112–0.123) | 0.554 [0.537, 0.570] (0.540–0.553) | 0.115 [0.103, 0.127] (0.109–0.114) |
| InceptionTime1D, band-limited | 0.575 [0.557, 0.591] (0.555–0.571) | 0.126 [0.109, 0.143] (0.114–0.120) | 0.559 [0.543, 0.575] (0.526–0.566) | 0.124 [0.112, 0.136] (0.113–0.124) |
| Stack, ResNet1D-SE raw | 0.577 [0.561, 0.593] (0.568–0.577) | 0.086 [0.047, 0.116] (0.079–0.085) | 0.559 [0.543, 0.574] (0.551–0.557) | 0.112 [0.100, 0.123] (0.109–0.111) |
| Stack, ResNet1D-SE band-limited | 0.575 [0.559, 0.591] (0.567–0.570) | 0.085 [0.044, 0.117] (0.075–0.087) | 0.567 [0.551, 0.583] (0.560–0.567) | 0.117 [0.104, 0.128] (0.113–0.117) |
| Stack, InceptionTime1D raw | 0.567 [0.550, 0.583] (0.547–0.567) | 0.081 [0.040, 0.114] (0.076–0.082) | 0.553 [0.537, 0.569] (0.548–0.551) | 0.111 [0.099, 0.123] (0.107–0.113) |
| Stack, InceptionTime1D band-limited | 0.574 [0.558, 0.590] (0.559–0.575) | 0.085 [0.050, 0.113] (0.078–0.085) | 0.557 [0.541, 0.573] (0.551–0.557) | 0.115 [0.103, 0.126] (0.110–0.119) |
| **NYHA III–IV** | | | | |
| Standard ECG | 0.665 [0.655, 0.675] | 0.618 [0.606, 0.631] | 0.680 [0.670, 0.691] | 0.639 [0.626, 0.651] |
| VCG-feature model | 0.696 [0.686, 0.706] | 0.646 [0.634, 0.658] | 0.716 [0.705, 0.726] | 0.664 [0.652, 0.676] |
| ResNet1D-SE, raw | 0.722 [0.712, 0.732] (0.720–0.722) | 0.675 [0.664, 0.687] (0.673–0.674) | 0.740 [0.730, 0.750] (0.737–0.739) | 0.689 [0.676, 0.701] (0.684–0.688) |
| ResNet1D-SE, band-limited | 0.721 [0.712, 0.731] (0.718–0.721) | 0.678 [0.666, 0.690] (0.674–0.678) | 0.744 [0.734, 0.754] (0.741–0.744) | 0.691 [0.679, 0.704] (0.687–0.690) |
| InceptionTime1D, raw | 0.724 [0.714, 0.734] (0.720–0.724) | 0.682 [0.670, 0.694] (0.678–0.682) | 0.742 [0.732, 0.752] (0.740–0.741) | 0.690 [0.678, 0.703] (0.687–0.688) |
| InceptionTime1D, band-limited | 0.724 [0.715, 0.734] (0.722–0.723) | 0.681 [0.669, 0.693] (0.678–0.680) | 0.744 [0.734, 0.753] (0.740–0.745) | 0.691 [0.679, 0.704] (0.687–0.689) |
| Stack, ResNet1D-SE raw | 0.720 [0.710, 0.729] (0.719–0.720) | 0.671 [0.659, 0.683] (0.669–0.671) | 0.740 [0.729, 0.749] (0.738–0.740) | 0.687 [0.675, 0.699] (0.685–0.687) |
| Stack, ResNet1D-SE band-limited | 0.719 [0.710, 0.729] (0.718–0.719) | 0.673 [0.661, 0.685] (0.671–0.673) | 0.742 [0.732, 0.752] (0.741–0.742) | 0.689 [0.677, 0.701] (0.686–0.689) |
| Stack, InceptionTime1D raw | 0.721 [0.711, 0.731] (0.719–0.722) | 0.675 [0.663, 0.687] (0.670–0.676) | 0.741 [0.731, 0.751] (0.739–0.741) | 0.688 [0.676, 0.701] (0.687–0.688) |
| Stack, InceptionTime1D band-limited | 0.722 [0.712, 0.731] (0.721–0.722) | 0.673 [0.661, 0.685] (0.670–0.674) | 0.742 [0.732, 0.752] (0.739–0.743) | 0.688 [0.676, 0.700] (0.686–0.687) |
| Target patients, log NT-proBNP | 9,784 | 7,330 | 9,566 | 7,790 |
| Target patients, other endpoints | 10,437 | 7,881 | 10,491 | 8,691 |

Values are $R^2$ (continuous endpoints) or AUROC (NYHA class III–IV) on the target vendor with 95% patient-cluster bootstrap CIs (10,000 replicates) in brackets and the range of single-seed estimates in parentheses. The main configuration is the band-limited ResNet1D-SE (SPAP $R^2$ 0.385 in G→M and 0.377 in M→G, overall cohort); the overall-cohort SPAP $R^2$ of the four network configurations in both directions ranges from 0.363 to 0.388.

**Supplementary Table S3.** Comparisons of the VCG-feature model with the standard ECG model.

| Split | Endpoint | Comparator | VCG-feature model minus comparator [95% CI] | Holm P |
|---|---|---|---|---|
| G→M, overall | log NT-proBNP | Standard ECG | +0.131 [+0.116, +0.145] | 0.0060 |
| G→M, overall | log NT-proBNP | Age and sex | +0.443 [+0.423, +0.463] | 0.0060 |
| G→M, overall | log NT-proBNP | Ungated atrial features | −0.001 [−0.003, +0.001] | 1.0000 |
| G→M, overall | SPAP | Standard ECG | +0.102 [+0.088, +0.115] | 0.0060 |
| G→M, overall | SPAP | Age and sex | +0.226 [+0.209, +0.242] | 0.0060 |
| G→M, overall | SPAP | Ungated atrial features | −0.001 [−0.004, +0.002] | 1.0000 |

| Split | Endpoint | Comparator | VCG-feature model minus comparator [95% CI] | Holm P |
|---|---|---|---|---|
| G→M, overall | LAD | Standard ECG | +0.079 [+0.063, +0.093] | 0.0060 |
| G→M, overall | LAD | Age and sex | +0.252 [+0.234, +0.269] | 0.0060 |
| G→M, overall | LAD | Ungated atrial features | −0.002 [−0.006, +0.003] | 1.0000 |
| G→M, overall | LVEF | Standard ECG | +0.087 [+0.066, +0.106] | 0.0060 |
| G→M, overall | LVEF | Age and sex | +0.400 [+0.373, +0.424] | 0.0060 |
| G→M, overall | LVEF | Ungated atrial features | −0.001 [−0.004, +0.002] | 1.0000 |
| G→M, overall | NYHA III–IV | Standard ECG | +0.031 [+0.024, +0.037] | 0.0060 |
| G→M, overall | NYHA III–IV | Age and sex | +0.172 [+0.159, +0.185] | 0.0060 |
| G→M, overall | NYHA III–IV | Ungated atrial features | −0.001 [−0.0025, +0.0003] | 1.0000 |
| G→M, preserved EF | log NT-proBNP | Standard ECG | +0.104 [+0.088, +0.118] | 0.0060 |
| G→M, preserved EF | log NT-proBNP | Age and sex | +0.300 [+0.279, +0.320] | 0.0060 |
| G→M, preserved EF | log NT-proBNP | Ungated atrial features | −0.001 [−0.003, +0.001] | 1.0000 |
| G→M, preserved EF | SPAP | Standard ECG | +0.098 [+0.064, +0.127] | 0.0060 |
| G→M, preserved EF | SPAP | Age and sex | +0.181 [+0.145, +0.213] | 0.0060 |
| G→M, preserved EF | SPAP | Ungated atrial features | +0.000 [−0.004, +0.004] | 1.0000 |
| G→M, preserved EF | LAD | Standard ECG | +0.061 [+0.036, +0.082] | 0.0060 |
| G→M, preserved EF | LAD | Age and sex | +0.143 [+0.116, +0.167] | 0.0060 |
| G→M, preserved EF | LAD | Ungated atrial features | +0.004 [−0.003, +0.012] | 1.0000 |
| G→M, preserved EF | LVEF | Standard ECG | −0.042 [−0.118, +0.015] | 1.0000 |
| G→M, preserved EF | LVEF | Age and sex | −0.001 [−0.077, +0.057] | 1.0000 |
| G→M, preserved EF | LVEF | Ungated atrial features | −0.005 [−0.007, −0.002] | 0.0286 |
| G→M, preserved EF | NYHA III–IV | Standard ECG | +0.027 [+0.020, +0.035] | 0.0060 |
| G→M, preserved EF | NYHA III–IV | Age and sex | +0.102 [+0.089, +0.116] | 0.0060 |
| G→M, preserved EF | NYHA III–IV | Ungated atrial features | −0.002 [−0.0034, −0.0001] | 0.7839 |
| M→G, overall | log NT-proBNP | Standard ECG | +0.139 [+0.127, +0.151] | 0.0060 |
| M→G, overall | log NT-proBNP | Age and sex | +0.438 [+0.421, +0.456] | 0.0060 |
| M→G, overall | log NT-proBNP | Ungated atrial features | +0.000 [−0.001, +0.001] | 1.0000 |
| M→G, overall | SPAP | Standard ECG | +0.097 [+0.072, +0.120] | 0.0060 |
| M→G, overall | SPAP | Age and sex | +0.238 [+0.209, +0.264] | 0.0060 |
| M→G, overall | SPAP | Ungated atrial features | +0.002 [−0.001, +0.005] | 1.0000 |
| M→G, overall | LAD | Standard ECG | +0.081 [+0.065, +0.095] | 0.0060 |
| M→G, overall | LAD | Age and sex | +0.243 [+0.224, +0.261] | 0.0060 |
| M→G, overall | LAD | Ungated atrial features | +0.002 [−0.001, +0.005] | 1.0000 |
| M→G, overall | LVEF | Standard ECG | +0.101 [+0.088, +0.112] | 0.0060 |
| M→G, overall | LVEF | Age and sex | +0.417 [+0.399, +0.435] | 0.0060 |
| M→G, overall | LVEF | Ungated atrial features | −0.002 [−0.0029, −0.0005] | 0.1197 |
| M→G, overall | NYHA III–IV | Standard ECG | +0.035 [+0.029, +0.042] | 0.0060 |
| M→G, overall | NYHA III–IV | Age and sex | +0.143 [+0.129, +0.157] | 0.0060 |
| M→G, overall | NYHA III–IV | Ungated atrial features | +0.000 [−0.001, +0.001] | 1.0000 |
| M→G, preserved EF | log NT-proBNP | Standard ECG | +0.115 [+0.100, +0.128] | 0.0060 |
| M→G, preserved EF | log NT-proBNP | Age and sex | +0.280 [+0.261, +0.299] | 0.0060 |
| M→G, preserved EF | log NT-proBNP | Ungated atrial features | +0.000 [−0.002, +0.001] | 1.0000 |
| M→G, preserved EF | SPAP | Standard ECG | +0.090 [+0.036, +0.135] | 0.0060 |
| M→G, preserved EF | SPAP | Age and sex | +0.162 [+0.104, +0.212] | 0.0060 |
| M→G, preserved EF | SPAP | Ungated atrial features | +0.001 [−0.003, +0.004] | 1.0000 |
| M→G, preserved EF | LAD | Standard ECG | +0.073 [+0.055, +0.091] | 0.0060 |
| M→G, preserved EF | LAD | Age and sex | +0.144 [+0.123, +0.164] | 0.0060 |
| M→G, preserved EF | LAD | Ungated atrial features | +0.002 [−0.002, +0.007] | 1.0000 |
| M→G, preserved EF | LVEF | Standard ECG | +0.034 [+0.026, +0.041] | 0.0060 |
| M→G, preserved EF | LVEF | Age and sex | +0.067 [+0.056, +0.077] | 0.0060 |
| M→G, preserved EF | LVEF | Ungated atrial features | −0.001 [−0.0022, +0.0001] | 1.0000 |
| M→G, preserved EF | NYHA III–IV | Standard ECG | +0.025 [+0.017, +0.033] | 0.0060 |
| M→G, preserved EF | NYHA III–IV | Age and sex | +0.078 [+0.064, +0.093] | 0.0060 |

| Split | Endpoint | Comparator | VCG-feature model minus comparator [95% CI] | Holm P |
| --- | --- | --- | --- | --- |
| M→G, preserved EF | NYHA III–IV | Ungated atrial features | +0.000 [−0.001, +0.001] | 1.0000 |

Differences are in $R^2$ (continuous endpoints) or AUROC (NYHA class III–IV). P values come from 10,000 within-patient prediction swaps and are Holm-adjusted over 60 tests.

**Supplementary Table S4.** Linear ECG models on the target vendor.

| Split | Endpoint | Standard ECG | VCG-feature | Ungated | Age and sex | Hardware only |
| --- | --- | --- | --- | --- | --- | --- |
| G→M, overall | log NT-proBNP | 0.166 | 0.297 | 0.298 | −0.146 | −0.157 |
| G→M, overall | SPAP | 0.067 | 0.169 | 0.170 | −0.057 | −0.040 |
| G→M, overall | LAD | 0.164 | 0.243 | 0.244 | −0.009 | −0.064 |
| G→M, overall | LVEF | 0.299 | 0.387 | 0.387 | −0.013 | −0.202 |
| G→M, overall | NYHA III–IV | 0.665 | 0.696 | 0.697 | 0.524 | 0.539 |
| G→M, preserved EF | log NT-proBNP | 0.076 | 0.180 | 0.181 | −0.121 | −0.222 |
| G→M, preserved EF | SPAP | 0.041 | 0.139 | 0.138 | −0.043 | −0.045 |
| G→M, preserved EF | LAD | 0.078 | 0.140 | 0.135 | −0.003 | −0.017 |
| G→M, preserved EF | LVEF | 0.038 | −0.004 | 0.001 | −0.003 | −0.013 |
| G→M, preserved EF | NYHA III–IV | 0.618 | 0.646 | 0.647 | 0.543 | 0.514 |
| M→G, overall | log NT-proBNP | 0.163 | 0.302 | 0.303 | −0.136 | −0.216 |
| M→G, overall | SPAP | 0.024 | 0.121 | 0.119 | −0.117 | −0.066 |
| M→G, overall | LAD | 0.153 | 0.233 | 0.231 | −0.009 | −0.001 |
| M→G, overall | LVEF | 0.275 | 0.376 | 0.377 | −0.041 | −0.049 |
| M→G, overall | NYHA III–IV | 0.680 | 0.716 | 0.716 | 0.572 | 0.541 |
| M→G, preserved EF | log NT-proBNP | 0.067 | 0.181 | 0.182 | −0.099 | −0.181 |
| M→G, preserved EF | SPAP | −0.037 | 0.053 | 0.052 | −0.109 | −0.023 |
| M→G, preserved EF | LAD | 0.099 | 0.173 | 0.170 | 0.028 | 0.004 |
| M→G, preserved EF | LVEF | 0.038 | 0.072 | 0.073 | 0.005 | −0.003 |
| M→G, preserved EF | NYHA III–IV | 0.639 | 0.664 | 0.664 | 0.586 | 0.501 |

Point estimates of $R^2$ (continuous endpoints) or AUROC (NYHA class III–IV). The hardware-only model uses the three spectral features of the unfiltered signal.

**Supplementary Table S5.** Mean censored test log-likelihood of Tobit models for NT-proBNP.

| Split | ECG age and sex | ECG VCG features | Echocardiography baseline | Echocardiography congestion |
| --- | --- | --- | --- | --- |
| G→M, overall | −1.434 | −1.161 | −1.272 | −1.140 |
| G→M, preserved EF | −1.347 | −1.168 | −1.312 | −1.152 |
| M→G, overall | −1.344 | −1.096 | −1.179 | −1.061 |
| M→G, preserved EF | −1.201 | −1.058 | −1.175 | −1.050 |

Higher values indicate better fit to exact and censored NT-proBNP values.

**Supplementary Table S6.** Transfer from the source vendor to the target vendor.

| Endpoint and model | G→M overall | G→M preserved EF | M→G overall | M→G preserved EF |
| --- | --- | --- | --- | --- |
| **log NT-proBNP** | | | | |
| Standard ECG | 0.241 → 0.166 (−0.075 [−0.098, −0.053]) | 0.166 → 0.076 (−0.090 [−0.116, −0.065]) | 0.237 → 0.163 (−0.073 [−0.096, −0.050]) | 0.166 → 0.067 (−0.100 [−0.127, −0.072]) |
| VCG-feature model | 0.358 → 0.297 (−0.061 [−0.089, −0.034]) | 0.255 → 0.180 (−0.075 [−0.109, −0.038]) | 0.351 → 0.302 (−0.049 [−0.075, −0.021]) | 0.249 → 0.181 (−0.068 [−0.103, −0.028]) |
| ResNet1D-SE, raw | 0.544 → 0.526 (−0.018 [−0.037, +0.001]) | 0.434 → 0.410 (−0.024 [−0.050, +0.003]) | 0.530 → 0.519 (−0.011 [−0.030, +0.008]) | 0.441 → 0.401 (−0.040 [−0.065, −0.016]) |
| ResNet1D-SE, band-limited | 0.546 → 0.514 (−0.032 [−0.052, −0.012]) | 0.445 → 0.425 (−0.020 [−0.045, +0.005]) | 0.542 → 0.545 (+0.003 [−0.015, +0.022]) | 0.453 → 0.436 (−0.017 [−0.041, +0.007]) |
| InceptionTime1D, raw | 0.532 → 0.508 (−0.024 [−0.043, −0.005]) | 0.437 → 0.416 (−0.021 [−0.048, +0.006]) | 0.530 → 0.523 (−0.008 [−0.025, +0.010]) | 0.436 → 0.407 (−0.029 [−0.052, −0.005]) |
| InceptionTime1D, band-limited | 0.541 → 0.518 (−0.023 [−0.043, −0.003]) | 0.436 → 0.416 (−0.020 [−0.045, +0.004]) | 0.533 → 0.536 (+0.003 [−0.015, +0.020]) | 0.439 → 0.423 (−0.016 [−0.039, +0.006]) |

| Endpoint and model | G→M overall | G→M preserved EF | M→G overall | M→G preserved EF |
| --- | --- | --- | --- | --- |
| Stack, ResNet1D-SE raw | 0.544 → 0.522 (−0.023 [−0.042, −0.003]) | 0.432 → 0.404 (−0.028 [−0.054, −0.003]) | 0.530 → 0.510 (−0.020 [−0.0394, −0.0001]) | 0.445 → 0.390 (−0.055 [−0.079, −0.031]) |
| Stack, ResNet1D-SE band-limited | 0.551 → 0.518 (−0.033 [−0.052, −0.013]) | 0.445 → 0.421 (−0.024 [−0.050, +0.001]) | 0.538 → 0.537 (−0.001 [−0.021, +0.019]) | 0.450 → 0.424 (−0.026 [−0.050, −0.002]) |
| Stack, InceptionTime1D raw | 0.535 → 0.508 (−0.028 [−0.048, −0.007]) | 0.432 → 0.411 (−0.022 [−0.048, +0.004]) | 0.532 → 0.518 (−0.014 [−0.034, +0.005]) | 0.434 → 0.396 (−0.039 [−0.064, −0.013]) |
| Stack, InceptionTime1D band-limited | 0.543 → 0.519 (−0.025 [−0.044, −0.005]) | 0.433 → 0.404 (−0.029 [−0.055, −0.003]) | 0.534 → 0.533 (−0.001 [−0.020, +0.018]) | 0.438 → 0.413 (−0.024 [−0.0484, −0.0001]) |
| **SPAP** | | | | |
| Standard ECG | 0.095 → 0.067 (−0.028 [−0.044, −0.012]) | 0.065 → 0.041 (−0.024 [−0.040, −0.008]) | 0.114 → 0.024 (−0.090 [−0.120, −0.063]) | 0.101 → −0.037 (−0.138 [−0.185, −0.097]) |
| VCG-feature model | 0.170 → 0.169 (−0.002 [−0.028, +0.026]) | 0.132 → 0.139 (+0.007 [−0.040, +0.053]) | 0.210 → 0.121 (−0.089 [−0.134, −0.047]) | 0.221 → 0.053 (−0.169 [−0.250, −0.096]) |
| ResNet1D-SE, raw | 0.338 → 0.377 (+0.039 [−0.001, +0.081]) | 0.324 → 0.400 (+0.076 [+0.020, +0.134]) | 0.396 → 0.363 (−0.033 [−0.079, +0.010]) | 0.432 → 0.328 (−0.104 [−0.172, −0.037]) |
| ResNet1D-SE, band-limited | 0.351 → 0.385 (+0.034 [−0.009, +0.075]) | 0.346 → 0.408 (+0.062 [+0.003, +0.124]) | 0.405 → 0.377 (−0.028 [−0.074, +0.016]) | 0.436 → 0.351 (−0.085 [−0.151, −0.020]) |
| InceptionTime1D, raw | 0.334 → 0.380 (+0.046 [+0.004, +0.089]) | 0.341 → 0.408 (+0.067 [+0.007, +0.129]) | 0.392 → 0.366 (−0.026 [−0.071, +0.016]) | 0.432 → 0.336 (−0.096 [−0.163, −0.030]) |
| InceptionTime1D, band-limited | 0.343 → 0.388 (+0.045 [−0.001, +0.092]) | 0.342 → 0.407 (+0.066 [+0.006, +0.128]) | 0.397 → 0.367 (−0.030 [−0.076, +0.013]) | 0.431 → 0.348 (−0.083 [−0.149, −0.018]) |
| Stack, ResNet1D-SE raw | 0.333 → 0.367 (+0.034 [−0.003, +0.071]) | 0.315 → 0.375 (+0.060 [+0.005, +0.116]) | 0.390 → 0.356 (−0.034 [−0.079, +0.009]) | 0.419 → 0.330 (−0.090 [−0.157, −0.024]) |
| Stack, ResNet1D-SE band-limited | 0.340 → 0.372 (+0.032 [−0.006, +0.071]) | 0.333 → 0.386 (+0.053 [−0.004, +0.111]) | 0.396 → 0.370 (−0.025 [−0.070, +0.018]) | 0.413 → 0.345 (−0.067 [−0.140, +0.007]) |
| Stack, InceptionTime1D raw | 0.331 → 0.367 (+0.036 [−0.002, +0.074]) | 0.332 → 0.384 (+0.052 [−0.005, +0.110]) | 0.393 → 0.355 (−0.037 [−0.082, +0.005]) | 0.405 → 0.331 (−0.074 [−0.149, +0.004]) |
| Stack, InceptionTime1D band-limited | 0.337 → 0.366 (+0.028 [−0.011, +0.068]) | 0.325 → 0.377 (+0.052 [−0.005, +0.111]) | 0.394 → 0.360 (−0.034 [−0.079, +0.009]) | 0.407 → 0.339 (−0.068 [−0.139, +0.002]) |
| **LAD** | | | | |
| Standard ECG | 0.164 → 0.164 (+0.000 [−0.021, +0.020]) | 0.110 → 0.078 (−0.031 [−0.052, −0.012]) | 0.174 → 0.153 (−0.022 [−0.0428, −0.0003]) | 0.088 → 0.099 (+0.011 [−0.007, +0.030]) |
| VCG-feature model | 0.246 → 0.243 (−0.004 [−0.030, +0.023]) | 0.183 → 0.140 (−0.044 [−0.079, −0.009]) | 0.255 → 0.233 (−0.022 [−0.050, +0.008]) | 0.156 → 0.173 (+0.017 [−0.016, +0.053]) |
| ResNet1D-SE, raw | 0.286 → 0.305 (+0.019 [−0.003, +0.042]) | 0.179 → 0.160 (−0.019 [−0.043, +0.006]) | 0.306 → 0.277 (−0.029 [−0.054, −0.005]) | 0.168 → 0.161 (−0.007 [−0.030, +0.018]) |
| ResNet1D-SE, band-limited | 0.293 → 0.307 (+0.014 [−0.009, +0.037]) | 0.190 → 0.174 (−0.016 [−0.039, +0.008]) | 0.314 → 0.287 (−0.027 [−0.052, −0.003]) | 0.177 → 0.181 (+0.004 [−0.019, +0.029]) |
| InceptionTime1D, raw | 0.277 → 0.292 (+0.015 [−0.007, +0.039]) | 0.188 → 0.168 (−0.020 [−0.044, +0.004]) | 0.299 → 0.267 (−0.032 [−0.056, −0.009]) | 0.169 → 0.166 (−0.003 [−0.023, +0.019]) |
| InceptionTime1D, band-limited | 0.286 → 0.308 (+0.022 [−0.001, +0.045]) | 0.185 → 0.166 (−0.019 [−0.043, +0.004]) | 0.306 → 0.276 (−0.030 [−0.054, −0.007]) | 0.173 → 0.176 (+0.003 [−0.018, +0.026]) |
| Stack, ResNet1D-SE raw | 0.304 → 0.317 (+0.013 [−0.011, +0.037]) | 0.206 → 0.172 (−0.034 [−0.067, −0.003]) | 0.310 → 0.299 (−0.010 [−0.041, +0.023]) | 0.184 → 0.200 (+0.017 [−0.016, +0.055]) |
| Stack, ResNet1D-SE band-limited | 0.308 → 0.318 (+0.011 [−0.014, +0.035]) | 0.213 → 0.173 (−0.040 [−0.076, −0.006]) | 0.317 → 0.308 (−0.010 [−0.040, +0.023]) | 0.191 → 0.209 (+0.018 [−0.015, +0.055]) |
| Stack, InceptionTime1D raw | 0.301 → 0.313 (+0.012 [−0.013, +0.037]) | 0.214 → 0.177 (−0.037 [−0.070, −0.005]) | 0.307 → 0.297 (−0.010 [−0.041, +0.023]) | 0.186 → 0.201 (+0.015 [−0.019, +0.054]) |
| Stack, InceptionTime1D band-limited | 0.305 → 0.318 (+0.012 [−0.012, +0.037]) | 0.209 → 0.177 (−0.032 [−0.063, −0.001]) | 0.312 → 0.301 (−0.011 [−0.041, +0.021]) | 0.189 → 0.205 (+0.016 [−0.017, +0.054]) |
| **LVEF** | | | | |
| Standard ECG | 0.280 → 0.299 (+0.019 [−0.006, +0.044]) | 0.042 → 0.038 (−0.004 [−0.017, +0.010]) | 0.305 → 0.275 (−0.030 [−0.057, −0.004]) | 0.044 → 0.038 (−0.006 [−0.019, +0.008]) |
| VCG-feature model | 0.381 → 0.387 (+0.006 [−0.028, +0.038]) | 0.067 → −0.004 (−0.071 [−0.152, −0.008]) | 0.405 → 0.376 (−0.029 [−0.0577, −0.0003]) | 0.060 → 0.072 (+0.011 [−0.006, +0.030]) |
| ResNet1D-SE, raw | 0.565 → 0.558 (−0.007 [−0.034, +0.020]) | 0.120 → 0.127 (+0.007 [−0.017, +0.031]) | 0.573 → 0.566 (−0.008 [−0.030, +0.015]) | 0.113 → 0.117 (+0.004 [−0.017, +0.025]) |
| ResNet1D-SE, band-limited | 0.566 → 0.571 (+0.005 [−0.020, +0.030]) | 0.119 → 0.131 (+0.011 [−0.011, +0.034]) | 0.579 → 0.576 (−0.003 [−0.026, +0.019]) | 0.113 → 0.125 (+0.011 [−0.011, +0.034]) |
| InceptionTime1D, raw | 0.555 → 0.563 (+0.009 [−0.017, +0.034]) | 0.116 → 0.127 (+0.011 [−0.014, +0.035]) | 0.573 → 0.554 (−0.018 [−0.041, +0.004]) | 0.110 → 0.115 (+0.005 [−0.015, +0.025]) |
| InceptionTime1D, band-limited | 0.561 → 0.575 (+0.013 [−0.012, +0.038]) | 0.119 → 0.126 (+0.007 [−0.015, +0.030]) | 0.572 → 0.559 (−0.013 [−0.034, +0.009]) | 0.110 → 0.124 (+0.014 [−0.005, +0.033]) |
| Stack, ResNet1D-SE raw | 0.567 → 0.577 (+0.011 [−0.013, +0.035]) | 0.111 → 0.086 (−0.025 [−0.066, +0.009]) | 0.567 → 0.559 (−0.008 [−0.032, +0.017]) | 0.078 → 0.112 (+0.034 [−0.013, +0.111]) |
| Stack, ResNet1D-SE band-limited | 0.568 → 0.575 (+0.007 [−0.017, +0.032]) | 0.109 → 0.085 (−0.024 [−0.067, +0.012]) | 0.574 → 0.567 (−0.007 [−0.029, +0.016]) | 0.083 → 0.117 (+0.033 [−0.006, +0.094]) |
| Stack, InceptionTime1D raw | 0.559 → 0.567 (+0.008 [−0.017, +0.033]) | 0.111 → 0.081 (−0.031 [−0.074, +0.006]) | 0.566 → 0.553 (−0.013 [−0.036, +0.011]) | 0.079 → 0.111 (+0.032 [−0.005, +0.090]) |
| Stack, InceptionTime1D band-limited | 0.563 → 0.574 (+0.011 [−0.014, +0.036]) | 0.106 → 0.085 (−0.022 [−0.060, +0.011]) | 0.565 → 0.557 (−0.007 [−0.030, +0.017]) | 0.082 → 0.115 (+0.033 [−0.003, +0.087]) |
| **NYHA III–IV** | | | | |
| Standard ECG | 0.684 → 0.665 (−0.019 [−0.033, −0.004]) | 0.645 → 0.618 (−0.027 [−0.044, −0.009]) | 0.668 → 0.680 (+0.013 [−0.002, +0.028]) | 0.623 → 0.639 (+0.016 [−0.002, +0.033]) |
| VCG-feature model | 0.720 → 0.696 (−0.024 [−0.038, −0.010]) | 0.669 → 0.646 (−0.023 [−0.040, −0.006]) | 0.698 → 0.716 (+0.018 [+0.004, +0.032]) | 0.651 → 0.664 (+0.013 [−0.004, +0.030]) |
| ResNet1D-SE, raw | 0.740 → 0.722 (−0.018 [−0.032, −0.005]) | 0.689 → 0.675 (−0.013 [−0.031, +0.004]) | 0.722 → 0.740 (+0.018 [+0.004, +0.032]) | 0.676 → 0.689 (+0.013 [−0.004, +0.030]) |
| ResNet1D-SE, band-limited | 0.742 → 0.721 (−0.020 [−0.034, −0.007]) | 0.688 → 0.678 (−0.010 [−0.027, +0.007]) | 0.724 → 0.744 (+0.020 [+0.006, +0.034]) | 0.678 → 0.691 (+0.014 [−0.003, +0.031]) |
| InceptionTime1D, raw | 0.740 → 0.724 (−0.016 [−0.029, −0.002]) | 0.687 → 0.682 (−0.005 [−0.023, +0.012]) | 0.722 → 0.742 (+0.020 [+0.007, +0.034]) | 0.678 → 0.690 (+0.012 [−0.005, +0.029]) |
| InceptionTime1D, band-limited | 0.743 → 0.724 (−0.019 [−0.032, −0.005]) | 0.687 → 0.681 (−0.006 [−0.023, +0.010]) | 0.724 → 0.744 (+0.020 [+0.006, +0.033]) | 0.678 → 0.691 (+0.013 [−0.004, +0.030]) |
| Stack, ResNet1D-SE raw | 0.740 → 0.720 (−0.020 [−0.034, −0.006]) | 0.685 → 0.671 (−0.014 [−0.031, +0.002]) | 0.720 → 0.740 (+0.019 [+0.005, +0.033]) | 0.674 → 0.687 (+0.013 [−0.004, +0.030]) |
| Stack, ResNet1D-SE band-limited | 0.741 → 0.719 (−0.022 [−0.035, −0.008]) | 0.684 → 0.673 (−0.011 [−0.028, +0.006]) | 0.722 → 0.742 (+0.021 [+0.007, +0.035]) | 0.676 → 0.689 (+0.013 [−0.004, +0.031]) |
| Stack, InceptionTime1D raw | 0.740 → 0.721 (−0.019 [−0.033, −0.005]) | 0.685 → 0.675 (−0.010 [−0.027, +0.007]) | 0.721 → 0.741 (+0.020 [+0.007, +0.034]) | 0.676 → 0.688 (+0.012 [−0.005, +0.030]) |
| Stack, InceptionTime1D band-limited | 0.742 → 0.722 (−0.020 [−0.034, −0.007]) | 0.685 → 0.673 (−0.012 [−0.029, +0.005]) | 0.721 → 0.742 (+0.020 [+0.007, +0.034]) | 0.678 → 0.688 (+0.010 [−0.007, +0.028]) |

Cells give source OOF performance → target performance (target minus source [95% CI]); values above zero are gains on transfer and values below zero losses. Source and target patients are resampled independently. DL source values use one OOF fold prediction per patient and seed and DL target values the average of three fold networks; standard ECG and VCG-feature source values come from refits within the outer folds. Stack source values come from 3-way patient cross-fitting inside the outer folds (Methods).

**Supplementary Table S7.** Stack minus deep learning.

| Split | Endpoint | ResNet1D-SE, raw | ResNet1D-SE, band-limited | InceptionTime1D, raw | InceptionTime1D, band-limited |
|---|---|---|---|---|---|
| G→M, overall | log NT-proBNP | −0.004 [−0.0077, +0.0003]; P = 1.000 | +0.004 [+0.0000, +0.0084]; P = 1.000 | +0.000 [−0.004, +0.004]; P = 1.000 | +0.001 [−0.003, +0.005]; P = 1.000 |
| G→M, overall | SPAP | −0.010 [−0.016, −0.004]; P = 0.184 | −0.012 [−0.018, −0.006]; P = 0.040 | −0.013 [−0.019, −0.007]; P = 0.040 | −0.023 [−0.030, −0.014]; P = 0.040 |
| G→M, overall | LAD | +0.012 [+0.002, +0.020]; P = 0.920 | +0.011 [+0.003, +0.020]; P = 0.853 | +0.020 [+0.012, +0.029]; P = 0.040 | +0.010 [+0.001, +0.019]; P = 1.000 |
| G→M, overall | LVEF | +0.019 [+0.014, +0.025]; P = 0.040 | +0.004 [−0.001, +0.008]; P = 1.000 | +0.004 [−0.001, +0.009]; P = 1.000 | +0.000 [−0.005, +0.005]; P = 1.000 |
| G→M, overall | NYHA III–IV | −0.002 [−0.005, +0.001]; P = 1.000 | −0.002 [−0.005, +0.001]; P = 1.000 | −0.003 [−0.0058, +0.0000]; P = 1.000 | −0.002 [−0.0052, +0.0004]; P = 1.000 |
| G→M, preserved EF | log NT-proBNP | −0.006 [−0.0127, −0.0001]; P = 1.000 | −0.004 [−0.010, +0.001]; P = 1.000 | −0.006 [−0.013, +0.001]; P = 1.000 | −0.012 [−0.020, −0.005]; P = 0.331 |
| G→M, preserved EF | SPAP | −0.025 [−0.035, −0.015]; P = 0.040 | −0.023 [−0.032, −0.013]; P = 0.040 | −0.024 [−0.036, −0.012]; P = 0.040 | −0.031 [−0.042, −0.020]; P = 0.040 |
| G→M, preserved EF | LAD | +0.012 [−0.011, +0.031]; P = 1.000 | −0.001 [−0.028, +0.020]; P = 1.000 | +0.009 [−0.015, +0.027]; P = 1.000 | +0.011 [−0.009, +0.027]; P = 1.000 |
| G→M, preserved EF | LVEF | −0.041 [−0.076, −0.015]; P = 0.901 | −0.046 [−0.083, −0.018]; P = 0.805 | −0.046 [−0.083, −0.017]; P = 0.859 | −0.042 [−0.073, −0.018]; P = 0.550 |
| G→M, preserved EF | NYHA III–IV | −0.004 [−0.0089, −0.0001]; P = 1.000 | −0.005 [−0.009, −0.001]; P = 1.000 | −0.007 [−0.011, −0.002]; P = 0.228 | −0.008 [−0.013, −0.003]; P = 0.126 |
| M→G, overall | log NT-proBNP | −0.009 [−0.012, −0.005]; P = 0.040 | −0.008 [−0.011, −0.005]; P = 0.040 | −0.005 [−0.008, −0.002]; P = 0.387 | −0.002 [−0.005, +0.001]; P = 1.000 |
| M→G, overall | SPAP | −0.007 [−0.015, +0.001]; P = 1.000 | −0.007 [−0.0133, +0.0001]; P = 1.000 | −0.011 [−0.019, −0.003]; P = 0.888 | −0.007 [−0.014, +0.001]; P = 1.000 |
| M→G, overall | LAD | +0.023 [+0.013, +0.032]; P = 0.040 | +0.021 [+0.012, +0.030]; P = 0.040 | +0.030 [+0.020, +0.040]; P = 0.040 | +0.025 [+0.015, +0.034]; P = 0.040 |
| M→G, overall | LVEF | −0.007 [−0.011, −0.003]; P = 0.192 | −0.008 [−0.012, −0.005]; P = 0.040 | −0.001 [−0.006, +0.003]; P = 1.000 | −0.002 [−0.006, +0.002]; P = 1.000 |
| M→G, overall | NYHA III–IV | +0.000 [−0.003, +0.003]; P = 1.000 | −0.002 [−0.005, +0.001]; P = 1.000 | −0.001 [−0.004, +0.001]; P = 1.000 | −0.002 [−0.005, +0.001]; P = 1.000 |
| M→G, preserved EF | log NT-proBNP | −0.011 [−0.016, −0.005]; P = 0.040 | −0.012 [−0.017, −0.007]; P = 0.040 | −0.011 [−0.016, −0.006]; P = 0.040 | −0.010 [−0.015, −0.005]; P = 0.045 |
| M→G, preserved EF | SPAP | +0.002 [−0.008, +0.012]; P = 1.000 | −0.006 [−0.016, +0.004]; P = 1.000 | −0.004 [−0.017, +0.008]; P = 1.000 | −0.009 [−0.020, +0.002]; P = 1.000 |
| M→G, preserved EF | LAD | +0.039 [+0.025, +0.052]; P = 0.040 | +0.028 [+0.014, +0.040]; P = 0.040 | +0.035 [+0.020, +0.048]; P = 0.040 | +0.029 [+0.015, +0.042]; P = 0.040 |
| M→G, preserved EF | LVEF | −0.005 [−0.010, +0.001]; P = 1.000 | −0.008 [−0.014, −0.002]; P = 0.400 | −0.004 [−0.0091, +0.0005]; P = 1.000 | −0.009 [−0.015, −0.004]; P = 0.045 |
| M→G, preserved EF | NYHA III–IV | −0.002 [−0.006, +0.003]; P = 1.000 | −0.002 [−0.007, +0.002]; P = 1.000 | −0.002 [−0.007, +0.002]; P = 1.000 | −0.003 [−0.008, +0.001]; P = 1.000 |

Differences in $R^2$ or AUROC on the target vendor with 95% CIs; P values are Holm-adjusted over 400 contrasts.

**Supplementary Table S8.** Band-limited minus raw input.

| Split | Endpoint | ResNet1D-SE ensemble [95% CI] | ResNet1D-SE single seeds | ResNet1D-SE Holm P | InceptionTime1D ensemble [95% CI] | InceptionTime1D single seeds | InceptionTime1D Holm P |
|---|---|---|---|---|---|---|---|
| G→M, overall | log NT-proBNP | −0.011 [−0.014, −0.008] | −0.012–−0.010 | 0.040 | +0.010 [+0.007, +0.013] | −0.017–+0.033 | 0.040 |
| G→M, overall | SPAP | +0.007 [+0.003, +0.012] | +0.004–+0.016 | 0.228 | +0.008 [+0.002, +0.014] | −0.007–+0.010 | 0.714 |
| G→M, overall | LAD | +0.002 [−0.001, +0.005] | −0.005–+0.009 | 1.000 | +0.016 [+0.012, +0.019] | +0.005–+0.039 | 0.040 |
| G→M, overall | LVEF | +0.013 [+0.009, +0.018] | −0.002–+0.025 | 0.040 | +0.011 [+0.008, +0.015] | +0.001–+0.031 | 0.040 |
| G→M, overall | NYHA III–IV | −0.001 [−0.002, +0.001] | −0.002–+0.000 | 1.000 | +0.000 [−0.001, +0.001] | −0.002–+0.003 | 1.000 |
| G→M, preserved EF | log NT-proBNP | +0.015 [+0.011, +0.020] | +0.003–+0.047 | 0.040 | −0.001 [−0.005, +0.004] | −0.021–+0.032 | 1.000 |
| G→M, preserved EF | SPAP | +0.008 [+0.001, +0.015] | −0.002–+0.012 | 1.000 | −0.001 [−0.006, +0.005] | −0.016–+0.025 | 1.000 |
| G→M, preserved EF | LAD | +0.014 [+0.010, +0.019] | +0.012–+0.013 | 0.040 | −0.002 [−0.007, +0.002] | −0.014–+0.011 | 1.000 |
| G→M, preserved EF | LVEF | +0.004 [−0.002, +0.009] | −0.021–+0.003 | 1.000 | +0.000 [−0.006, +0.005] | −0.003–+0.003 | 1.000 |
| G→M, preserved EF | NYHA III–IV | +0.002 [+0.0003, +0.0046] | +0.001–+0.004 | 1.000 | −0.001 [−0.003, +0.001] | −0.004–+0.002 | 1.000 |
| M→G, overall | log NT-proBNP | +0.026 [+0.023, +0.030] | +0.018–+0.030 | 0.040 | +0.013 [+0.010, +0.016] | −0.025–+0.039 | 0.040 |
| M→G, overall | SPAP | +0.014 [+0.008, +0.021] | +0.004–+0.022 | 0.040 | +0.001 [−0.007, +0.008] | −0.014–+0.013 | 1.000 |
| M→G, overall | LAD | +0.010 [+0.006, +0.014] | +0.001–+0.027 | 0.040 | +0.009 [+0.006, +0.012] | −0.025–+0.034 | 0.040 |
| M→G, overall | LVEF | +0.010 [+0.006, +0.013] | −0.011–+0.018 | 0.040 | +0.005 [+0.002, +0.008] | −0.028–+0.015 | 0.117 |
| M→G, overall | NYHA III–IV | +0.004 [+0.002, +0.006] | +0.004–+0.004 | 0.040 | +0.001 [+0.0000, +0.0029] | +0.000–+0.004 | 1.000 |
| M→G, preserved EF | log NT-proBNP | +0.035 [+0.030, +0.040] | +0.002–+0.076 | 0.040 | +0.016 [+0.012, +0.020] | +0.010–+0.025 | 0.040 |
| M→G, preserved EF | SPAP | +0.023 [+0.015, +0.032] | +0.006–+0.034 | 0.040 | +0.012 [+0.004, +0.020] | +0.012–+0.019 | 0.365 |
| M→G, preserved EF | LAD | +0.020 [+0.016, +0.025] | −0.002–+0.048 | 0.040 | +0.010 [+0.007, +0.014] | −0.009–+0.030 | 0.040 |
| M→G, preserved EF | LVEF | +0.008 [+0.004, +0.012] | −0.001–+0.013 | 0.040 | +0.009 [+0.005, +0.012] | +0.000–+0.013 | 0.040 |
| M→G, preserved EF | NYHA III–IV | +0.002 [−0.0002, +0.0052] | +0.001–+0.004 | 1.000 | +0.001 [−0.002, +0.003] | −0.001–+0.002 | 1.000 |

Differences in $R^2$ or AUROC on the target vendor; single-seed ranges show the spread of the three seeds; P values are Holm-adjusted over 400 contrasts.

**Supplementary Table S9.** Deep learning minus the VCG-feature model after exclusion of grey-zone candidates.

| Split | Endpoint | Kept / excluded | ResNet1D-SE, raw | ResNet1D-SE, band-limited | InceptionTime1D, raw | InceptionTime1D, band-limited |
| --- | --- | --- | --- | --- | --- | --- |
| G→M, overall | log NT-proBNP | 4,945 / 4,839 | DL 0.422 / Δ +0.319 [+0.291, +0.347] | DL 0.407 / Δ +0.304 [+0.277, +0.332] | DL 0.398 / Δ +0.295 [+0.271, +0.321] | DL 0.410 / Δ +0.307 [+0.281, +0.333] |
| G→M, overall | SPAP | 5,151 / 5,286 | DL 0.348 / Δ +0.252 [+0.224, +0.279] | DL 0.358 / Δ +0.262 [+0.234, +0.288] | DL 0.352 / Δ +0.255 [+0.227, +0.283] | DL 0.364 / Δ +0.268 [+0.237, +0.298] |
| G→M, overall | LAD | 5,151 / 5,286 | DL 0.239 / Δ +0.069 [+0.048, +0.090] | DL 0.244 / Δ +0.073 [+0.053, +0.095] | DL 0.222 / Δ +0.052 [+0.030, +0.074] | DL 0.239 / Δ +0.069 [+0.048, +0.091] |
| G→M, overall | LVEF | 5,151 / 5,286 | DL 0.498 / Δ +0.193 [+0.162, +0.226] | DL 0.508 / Δ +0.202 [+0.173, +0.235] | DL 0.496 / Δ +0.191 [+0.161, +0.224] | DL 0.510 / Δ +0.205 [+0.176, +0.238] |
| G→M, overall | NYHA III–IV | 5,151 / 5,286 | DL 0.695 / Δ +0.033 [+0.021, +0.045] | DL 0.695 / Δ +0.032 [+0.020, +0.044] | DL 0.697 / Δ +0.035 [+0.023, +0.046] | DL 0.697 / Δ +0.034 [+0.022, +0.046] |
| G→M, preserved EF | log NT-proBNP | 2,930 / 4,400 | DL 0.316 / Δ +0.321 [+0.283, +0.360] | DL 0.335 / Δ +0.341 [+0.303, +0.379] | DL 0.323 / Δ +0.328 [+0.289, +0.367] | DL 0.325 / Δ +0.331 [+0.296, +0.367] |
| G→M, preserved EF | SPAP | 3,053 / 4,828 | DL 0.407 / Δ +0.334 [+0.286, +0.386] | DL 0.419 / Δ +0.346 [+0.297, +0.399] | DL 0.416 / Δ +0.343 [+0.293, +0.396] | DL 0.417 / Δ +0.344 [+0.295, +0.396] |
| G→M, preserved EF | LAD | 3,053 / 4,828 | DL 0.140 / Δ +0.033 [−0.001, +0.072] | DL 0.146 / Δ +0.039 [+0.005, +0.078] | DL 0.139 / Δ +0.031 [−0.002, +0.070] | DL 0.142 / Δ +0.035 [+0.003, +0.073] |
| G→M, preserved EF | LVEF | 3,053 / 4,828 | DL 0.127 / Δ +0.200 [+0.096, +0.345] | DL 0.129 / Δ +0.202 [+0.098, +0.346] | DL 0.125 / Δ +0.198 [+0.094, +0.343] | DL 0.127 / Δ +0.200 [+0.096, +0.345] |
| G→M, preserved EF | NYHA III–IV | 3,053 / 4,828 | DL 0.665 / Δ +0.038 [+0.022, +0.054] | DL 0.671 / Δ +0.044 [+0.028, +0.060] | DL 0.675 / Δ +0.048 [+0.032, +0.064] | DL 0.673 / Δ +0.046 [+0.030, +0.062] |
| M→G, overall | log NT-proBNP | 3,794 / 5,772 | DL 0.506 / Δ +0.200 [+0.177, +0.225] | DL 0.525 / Δ +0.220 [+0.196, +0.245] | DL 0.507 / Δ +0.202 [+0.179, +0.226] | DL 0.514 / Δ +0.209 [+0.186, +0.233] |
| M→G, overall | SPAP | 4,001 / 6,490 | DL 0.378 / Δ +0.223 [+0.181, +0.265] | DL 0.395 / Δ +0.239 [+0.198, +0.281] | DL 0.378 / Δ +0.222 [+0.182, +0.264] | DL 0.386 / Δ +0.230 [+0.188, +0.273] |
| M→G, overall | LAD | 4,001 / 6,490 | DL 0.212 / Δ +0.032 [+0.006, +0.059] | DL 0.219 / Δ +0.038 [+0.012, +0.066] | DL 0.192 / Δ +0.011 [−0.015, +0.038] | DL 0.205 / Δ +0.024 [−0.002, +0.051] |
| M→G, overall | LVEF | 4,001 / 6,490 | DL 0.516 / Δ +0.177 [+0.156, +0.200] | DL 0.528 / Δ +0.189 [+0.167, +0.211] | DL 0.498 / Δ +0.159 [+0.137, +0.182] | DL 0.505 / Δ +0.166 [+0.144, +0.188] |
| M→G, overall | NYHA III–IV | 4,001 / 6,490 | DL 0.746 / Δ +0.031 [+0.020, +0.042] | DL 0.752 / Δ +0.037 [+0.027, +0.048] | DL 0.746 / Δ +0.031 [+0.020, +0.041] | DL 0.748 / Δ +0.033 [+0.023, +0.044] |
| M→G, preserved EF | log NT-proBNP | 2,476 / 5,314 | DL 0.439 / Δ +0.198 [+0.168, +0.230] | DL 0.454 / Δ +0.213 [+0.183, +0.246] | DL 0.441 / Δ +0.200 [+0.170, +0.233] | DL 0.445 / Δ +0.204 [+0.173, +0.237] |
| M→G, preserved EF | SPAP | 2,669 / 6,022 | DL 0.387 / Δ +0.260 [+0.191, +0.339] | DL 0.405 / Δ +0.279 [+0.210, +0.358] | DL 0.394 / Δ +0.267 [+0.196, +0.347] | DL 0.404 / Δ +0.278 [+0.208, +0.357] |
| M→G, preserved EF | LAD | 2,669 / 6,022 | DL 0.124 / Δ −0.037 [−0.065, −0.006] | DL 0.150 / Δ −0.012 [−0.039, +0.019] | DL 0.126 / Δ −0.036 [−0.063, −0.005] | DL 0.137 / Δ −0.025 [−0.052, +0.007] |
| M→G, preserved EF | LVEF | 2,669 / 6,022 | DL 0.135 / Δ +0.054 [+0.036, +0.072] | DL 0.144 / Δ +0.062 [+0.043, +0.082] | DL 0.132 / Δ +0.051 [+0.034, +0.067] | DL 0.140 / Δ +0.059 [+0.042, +0.076] |
| M→G, preserved EF | NYHA III–IV | 2,669 / 6,022 | DL 0.707 / Δ +0.023 [+0.008, +0.038] | DL 0.712 / Δ +0.027 [+0.012, +0.042] | DL 0.708 / Δ +0.024 [+0.009, +0.038] | DL 0.710 / Δ +0.026 [+0.011, +0.040] |

Kept and excluded counts refer to target patients. DL is absolute performance after exclusion and Δ is DL minus the VCG-feature model. Scores are $R^2$ for continuous endpoints and AUROC for NYHA III–IV. Paired 95% CIs for Δ use 10,000 patient-cluster bootstrap replicates.

**Supplementary Table S10.** Echocardiographic backward congestion models.

| Split | Endpoint | Analysis | Target n | Baseline | Congestion | Increment [95% CI] | LVESV increment |
| --- | --- | --- | --- | --- | --- | --- | --- |
| G→M, overall | log NT-proBNP | Unadjusted | 9,784 | 0.145 | 0.323 | +0.178 [+0.163, +0.193] | +0.006 |
| G→M, overall | log NT-proBNP | Rhythm-adjusted | 9,784 | 0.154 | 0.325 | +0.171 [+0.156, +0.185] | +0.006 |
| G→M, overall | log NT-proBNP | Sinus rhythm only | 8,295 | 0.146 | 0.321 | +0.175 [+0.159, +0.192] | +0.006 |
| G→M, overall | NYHA III–IV | Unadjusted | 10,437 | 0.664 | 0.727 | +0.062 [+0.055, +0.069] | −0.001 |
| G→M, overall | NYHA III–IV | Rhythm-adjusted | 10,437 | 0.666 | 0.727 | +0.060 [+0.054, +0.068] | −0.001 |
| G→M, overall | NYHA III–IV | Sinus rhythm only | 8,913 | 0.655 | 0.719 | +0.064 [+0.056, +0.072] | +0.000 |
| G→M, preserved EF | log NT-proBNP | Unadjusted | 7,330 | −0.056 | 0.196 | +0.252 [+0.232, +0.273] | −0.003 |
| G→M, preserved EF | log NT-proBNP | Rhythm-adjusted | 7,330 | −0.036 | 0.202 | +0.238 [+0.217, +0.258] | −0.003 |
| G→M, preserved EF | log NT-proBNP | Sinus rhythm only | 6,391 | −0.059 | 0.184 | +0.242 [+0.220, +0.265] | −0.003 |
| G→M, preserved EF | NYHA III–IV | Unadjusted | 7,881 | 0.577 | 0.680 | +0.104 [+0.092, +0.115] | −0.002 |
| G→M, preserved EF | NYHA III–IV | Rhythm-adjusted | 7,881 | 0.578 | 0.680 | +0.101 [+0.090, +0.113] | −0.001 |
| G→M, preserved EF | NYHA III–IV | Sinus rhythm only | 6,917 | 0.568 | 0.672 | +0.104 [+0.091, +0.117] | −0.002 |
| M→G, overall | log NT-proBNP | Unadjusted | 9,566 | 0.172 | 0.347 | +0.175 [+0.163, +0.186] | +0.003 |
| M→G, overall | log NT-proBNP | Rhythm-adjusted | 9,566 | 0.182 | 0.348 | +0.167 [+0.156, +0.178] | +0.002 |
| M→G, overall | log NT-proBNP | Sinus rhythm only | 8,398 | 0.167 | 0.335 | +0.168 [+0.155, +0.180] | +0.002 |
| M→G, overall | NYHA III–IV | Unadjusted | 10,491 | 0.692 | 0.733 | +0.041 [+0.033, +0.049] | +0.000 |
| M→G, overall | NYHA III–IV | Rhythm-adjusted | 10,491 | 0.693 | 0.733 | +0.040 [+0.032, +0.048] | +0.000 |
| M→G, overall | NYHA III–IV | Sinus rhythm only | 9,287 | 0.683 | 0.723 | +0.041 [+0.032, +0.050] | +0.000 |
| M→G, preserved EF | log NT-proBNP | Unadjusted | 7,790 | −0.046 | 0.191 | +0.237 [+0.222, +0.254] | −0.002 |
| M→G, preserved EF | log NT-proBNP | Rhythm-adjusted | 7,790 | −0.026 | 0.195 | +0.220 [+0.205, +0.236] | −0.001 |
| M→G, preserved EF | log NT-proBNP | Sinus rhythm only | 6,972 | −0.057 | 0.170 | +0.228 [+0.210, +0.245] | −0.002 |
| M→G, preserved EF | NYHA III–IV | Unadjusted | 8,691 | 0.602 | 0.667 | +0.064 [+0.053, +0.076] | −0.002 |
| M→G, preserved EF | NYHA III–IV | Rhythm-adjusted | 8,691 | 0.604 | 0.666 | +0.062 [+0.051, +0.074] | −0.002 |
| M→G, preserved EF | NYHA III–IV | Sinus rhythm only | 7,839 | 0.592 | 0.655 | +0.063 [+0.050, +0.077] | −0.001 |

$R^2$ (log NT-proBNP) or AUROC (NYHA class III–IV) on the target vendor. Unadjusted intervals use 1,000 bootstrap replicates; rhythm-controlled intervals use 10,000. The rhythm-adjusted models add the ECG-derived irregular-rhythm flag and RR coefficient of variation; the sinus-only analysis restricts both vendors to ECG-classified sinus rhythm.

**Supplementary Table S11.** Deep learning minus the HGB model of 20 echocardiographic measurements.

| Split | Endpoint | HGB [95% CI] | ResNet1D-SE, raw | ResNet1D-SE, band-limited | InceptionTime1D, raw | InceptionTime1D, band-limited |
|---|---|---|---|---|---|---|
| G→M, overall | log NT-proBNP | 0.424 [0.406, 0.441] | +0.102 [+0.085, +0.120] | +0.091 [+0.073, +0.109] | +0.084 [+0.067, +0.101] | +0.094 [+0.077, +0.112] |
| G→M, overall | NYHA III–IV | 0.731 [0.721, 0.740] | −0.009 [−0.016, −0.001] | −0.009 [−0.017, −0.001] | −0.007 [−0.014, +0.001] | −0.006 [−0.014, +0.001] |
| G→M, preserved EF | log NT-proBNP | 0.290 [0.268, 0.312] | +0.120 [+0.096, +0.144] | +0.135 [+0.112, +0.158] | +0.126 [+0.102, +0.150] | +0.125 [+0.103, +0.149] |
| G→M, preserved EF | NYHA III–IV | 0.682 [0.670, 0.693] | −0.006 [−0.018, +0.005] | −0.004 [−0.015, +0.007] | +0.000 [−0.011, +0.011] | −0.001 [−0.012, +0.010] |
| M→G, overall | log NT-proBNP | 0.436 [0.420, 0.452] | +0.083 [+0.068, +0.098] | +0.109 [+0.094, +0.124] | +0.087 [+0.072, +0.102] | +0.100 [+0.084, +0.115] |
| M→G, overall | NYHA III–IV | 0.742 [0.732, 0.752] | −0.002 [−0.010, +0.006] | +0.002 [−0.006, +0.010] | +0.000 [−0.008, +0.009] | +0.002 [−0.006, +0.010] |
| M→G, preserved EF | log NT-proBNP | 0.286 [0.263, 0.308] | +0.115 [+0.094, +0.136] | +0.150 [+0.129, +0.172] | +0.121 [+0.100, +0.142] | +0.137 [+0.116, +0.158] |
| M→G, preserved EF | NYHA III–IV | 0.677 [0.665, 0.690] | +0.011 [−0.001, +0.023] | +0.014 [+0.002, +0.026] | +0.013 [+0.001, +0.025] | +0.014 [+0.002, +0.026] |

Differences in $R^2$ (log NT-proBNP) or AUROC (NYHA class III–IV) on the same target patients, with paired 95% CIs from 10,000 patient-cluster bootstrap replicates; these contrasts are outside the Holm families. Intervals with a bound that rounds to zero at three decimals are given to four decimals.

**Supplementary Table S12.** Deep learning minus the HGB congestion model.

| Split | Endpoint | HGB [95% CI] | ResNet1D-SE, raw | ResNet1D-SE, band-limited | InceptionTime1D, raw | InceptionTime1D, band-limited |
|---|---|---|---|---|---|---|
| G→M, overall | log NT-proBNP | 0.392 [0.373, 0.410] | +0.134 [+0.116, +0.152] | +0.122 [+0.105, +0.141] | +0.116 [+0.099, +0.134] | +0.126 [+0.109, +0.144] |
| G→M, overall | NYHA III–IV | 0.727 [0.717, 0.736] | −0.005 [−0.013, +0.003] | −0.006 [−0.013, +0.002] | −0.003 [−0.010, +0.005] | −0.003 [−0.010, +0.005] |
| G→M, preserved EF | log NT-proBNP | 0.254 [0.231, 0.277] | +0.156 [+0.131, +0.180] | +0.171 [+0.147, +0.195] | +0.162 [+0.137, +0.186] | +0.161 [+0.138, +0.185] |
| G→M, preserved EF | NYHA III–IV | 0.677 [0.665, 0.688] | −0.001 [−0.012, +0.010] | +0.001 [−0.010, +0.012] | +0.005 [−0.006, +0.016] | +0.004 [−0.007, +0.015] |
| M→G, overall | log NT-proBNP | 0.406 [0.390, 0.422] | +0.113 [+0.097, +0.128] | +0.139 [+0.124, +0.154] | +0.117 [+0.101, +0.132] | +0.129 [+0.114, +0.145] |
| M→G, overall | NYHA III–IV | 0.735 [0.724, 0.745] | +0.005 [−0.003, +0.013] | +0.010 [+0.002, +0.018] | +0.008 [−0.001, +0.016] | +0.009 [+0.001, +0.017] |
| M→G, preserved EF | log NT-proBNP | 0.251 [0.227, 0.274] | +0.150 [+0.129, +0.171] | +0.185 [+0.164, +0.207] | +0.156 [+0.135, +0.176] | +0.172 [+0.151, +0.193] |
| M→G, preserved EF | NYHA III–IV | 0.668 [0.655, 0.680] | +0.021 [+0.009, +0.033] | +0.024 [+0.012, +0.036] | +0.023 [+0.011, +0.035] | +0.024 [+0.012, +0.036] |

The HGB congestion model uses age, sex, LVEF, LAD, SPAP, RA and LVM. Paired 95% CIs as in Supplementary Table S11.

**Supplementary Table S13.** Vendor identification in the held-out probe set.

| Model | Vendor AUROC [95% CI] | Single-seed range |
|---|---|---|
| ResNet1D-SE, raw | 0.9972 [0.9960, 0.9981] | 0.9939–0.9958 |
| ResNet1D-SE, band-limited | 0.9511 [0.9451, 0.9568] | 0.9323–0.9419 |
| InceptionTime1D, raw | 0.9973 [0.9961, 0.9983] | 0.9935–0.9953 |
| InceptionTime1D, band-limited | 0.9657 [0.9608, 0.9702] | 0.9429–0.9519 |
| Hardware features (linear) | 0.9962 | – |
| Case mix (linear) | 0.6344 | – |
| Case mix plus VCG features (linear) | 0.6578 | – |
| VCG-feature increment over case mix | +0.0234 [0.013, 0.034] | – |
| ResNet1D-SE, band-limited minus raw | −0.046 [−0.052, −0.040] | Holm P = 0.0002 |
| InceptionTime1D, band-limited minus raw | −0.032 [−0.036, −0.027] | Holm P = 0.0002 |

The probe set comprised 4,098 patients from both vendors. DL intervals use 10,000 bootstrap replicates and the VCG-feature increment over case mix 1,000. The case-mix model uses 10 variables and the VCG-feature increment adds 52 waveform features (Supplementary Table S1). P values for the band-limited minus raw contrasts are Holm-adjusted within this family of two contrasts.

**Supplementary Table S14.** ECG-derived rhythm composition.

| Scope | Vendor | n | Sinus | Irregular | Indeterminate | Not classified | Fibrillatory ratio available |
|---|---|---|---|---|---|---|---|
| Patient representatives | G | 10,519 | 9,307 | 325 | 812 | 75 | 312 |
| Patient representatives | M | 10,457 | 8,928 | 465 | 940 | 124 | 446 |
| Archive records | G | 12,195 | 10,537 | 353 | 911 | 394 | 339 |
| Archive records | M | 12,418 | 10,170 | 503 | 1,050 | 695 | 482 |

Counts of patient representatives and archive records. Not classified, records without valid median-beat QRS boundaries.

**Supplementary Table S15.** Agreement between the two recordings of officially paired patients.

| Panel and measure | Model direction | Patients | ICC(A,1) [95% CI] | Mean difference, M minus G [95% CI] | Limits of agreement | Score, G record | Score, M record | Score, M minus G [95% CI] |
|---|---|---|---|---|---|---|---|---|
| **Panel 1. ECG features (216 pairs unless fewer valid)** | | | | | | | | |
| Mean spatial QRS-T angle (Kors), degrees | — | 207 | 0.68 | +1.6 | | | | |
| Mean spatial QRS-T angle (inverse Dower), degrees | — | 207 | 0.64 | +1.7 | | | | |
| QRS duration, ms | — | 210 | 0.85 | −0.5 | | | | |
| Spatial ventricular gradient magnitude | — | 207 | 0.51 | −5.3 | | | | |
| Sokolow–Lyon voltage, mV | — | 210 | 0.68 | +0.01 | | | | |
| Cornell voltage, mV | — | 210 | 0.70 | +0.04 | | | | |
| Heart rate, beats per minute | — | 216 | 0.42 | +3.0 | | | | |
| QTc (Fridericia), ms | — | 207 | 0.20 | −10.3 | | | | |
| 50-Hz notch depth, dB | — | 216 | −0.01 | −10.9 | | | | |
| High-frequency power ratio, dB | — | 216 | 0.09 | −10.9 | | | | |
| VCG-feature log NT-proBNP prediction (G→M model), log10 units | G→M | 216 | 0.75 | +0.033 | | | | |
| **Panel 2. Network estimates (ResNet1D-SE, band-limited; score is $R^2$, NYHA III–IV AUROC)** | | | | | | | | |
| log NT-proBNP | G→M | 216 (193 labelled) | 0.78 [0.71, 0.84] | +0.052 [−0.004, +0.109] | −0.779 to +0.883 | 0.440 | 0.557 | +0.117 [+0.009, +0.230] |
| log NT-proBNP | M→G | 216 (193 labelled) | 0.80 [0.73, 0.85] | +0.058 [+0.005, +0.110] | −0.711 to +0.826 | 0.527 | 0.587 | +0.060 [−0.017, +0.141] |
| SPAP | G→M | 216 | 0.76 [0.65, 0.84] | +0.55 [−0.13, +1.28] | −9.70 to +10.81 | 0.322 | 0.318 | −0.004 [−0.214, +0.160] |
| SPAP | M→G | 216 | 0.81 [0.70, 0.87] | +0.69 [−0.02, +1.40] | −9.78 to +11.16 | 0.421 | 0.341 | −0.080 [−0.312, +0.073] |
| LAD | G→M | 216 | 0.80 [0.73, 0.85] | +0.14 [−0.14, +0.43] | −4.09 to +4.37 | 0.266 | 0.237 | −0.029 [−0.189, +0.123] |
| LAD | M→G | 216 | 0.84 [0.78, 0.88] | +0.39 [+0.10, +0.68] | −3.90 to +4.67 | 0.189 | 0.216 | +0.027 [−0.151, +0.207] |
| LVEF | G→M | 216 | 0.86 [0.80, 0.90] | −0.54 [−1.24, +0.14] | −10.48 to +9.40 | 0.572 | 0.526 | −0.046 [−0.243, +0.119] |
| LVEF | M→G | 216 | 0.88 [0.83, 0.92] | −0.55 [−1.12, +0.02] | −8.94 to +7.85 | 0.611 | 0.536 | −0.075 [−0.241, +0.063] |
| NYHA III–IV | G→M | 216 | 0.81 [0.74, 0.87] | +0.017 [−0.002, +0.035] | −0.258 to +0.291 | 0.749 | 0.767 | +0.017 [−0.053, +0.089] |
| NYHA III–IV | M→G | 216 | 0.81 [0.75, 0.86] | +0.019 [+0.003, +0.035] | −0.212 to +0.250 | 0.751 | 0.769 | +0.018 [−0.058, +0.090] |

The 216 patients listed on both vendors in the official patient map, with eligible records on both, were held out of training and of the main test sets. ICC, intraclass correlation coefficient (absolute agreement); differences and limits of agreement are vendor-M minus vendor-G record, in the unit of the feature or endpoint (log10 units for NT-proBNP, mmHg for SPAP, mm for LAD, percentage points for LVEF). Panel 2 lists the three-seed, three-fold ensembles of the band-limited ResNet1D-SE trained on the model-direction vendor; the score is $R^2$ (AUROC for NYHA class III–IV) among patients with a valid label on both records; intervals are 95% patient bootstrap CIs (10,000 replicates). Hold-out counts: 340 patient clusters (879 records) were held out of training; of the 216 official pairs of the same patient on both vendors, 193 have an exact NT-proBNP value at both visits and form the paired-change analyses. The 193-pair ICC values, the sensitivity analyses, the size strata and the 39-patient mean difference are in Supplementary Table S29.

**Supplementary Table S16.** Feature groups, network reconstruction and incremental performance.

| Analysis | Configuration | Direction | Cohort | Group or endpoint | Features or model | n, share, $R^2$ or $\Delta R^2$ [95% CI] |
|---|---|---|---|---|---|---|
| Features | — | — | — | Atrial | P-wave terminal force in V1, ungated; P-wave duration in lead II, ungated; P-wave dispersion, ungated; PR interval, ungated | 4 |
| Features | — | — | — | Demographics | Age; Female sex indicator | 2 |

| Analysis | Configuration | Direction | Cohort | Group or endpoint | Features or model | n, share, $R^2$ or $\Delta R^2$ [95% CI] |
|---|---|---|---|---|---|---|
| Features | — | — | — | Depolarisation | QRS duration; Frontal QRS axis; Sokolow–Lyon voltage; Cornell voltage; Cornell voltage–duration product; Transverse QRS axis | 6 |
| Features | — | — | — | Rate rhythm | Heart rate; RR-interval coefficient of variation; RR-interval sample entropy; Root mean square of successive RR differences; P-wave consistency; P-wave presence; Sinus rhythm flag; Irregular rhythm flag; Indeterminate rhythm flag | 9 |
| Features | — | — | — | QRS–T geometry, repolarisation | Fridericia-corrected QT interval; Spatial angle between mean QRS and T vectors (Kors); Spatial ventricular gradient magnitude (Kors); Spatial angle between peak QRS and T vectors (Kors); Spatial T-vector dispersion (Kors); T-to-QRS magnitude ratio (Kors); Spatial ventricular gradient azimuth (Kors); Spatial ventricular gradient elevation (Kors) | 8 |
| Features | — | — | — | Right heart | Absolute frontal QRS axis excess above 90°; R/S ratio in V1; R-wave fraction in V1; S/R ratio in V5; S/R ratio in V6; Anterior T-wave gradient; Right ventricular strain voltage ratio | 7 |
| Shapley share | ResNet1D-SE band-limited | G→M | Overall | Atrial | Network estimate, 9,784 target patients | 12.7% |
| Shapley share | ResNet1D-SE band-limited | G→M | Overall | Demographics | Network estimate, 9,784 target patients | 0.8% |
| Shapley share | ResNet1D-SE band-limited | G→M | Overall | Depolarisation | Network estimate, 9,784 target patients | 21.0% |
| Shapley share | ResNet1D-SE band-limited | G→M | Overall | Rate rhythm | Network estimate, 9,784 target patients | 17.8% |
| Shapley share | ResNet1D-SE band-limited | G→M | Overall | QRS–T geometry, repolarisation | Network estimate, 9,784 target patients | 39.6% |
| Shapley share | ResNet1D-SE band-limited | G→M | Overall | Right heart | Network estimate, 9,784 target patients | 8.1% |
| Shapley share | ResNet1D-SE band-limited | G→M | Overall | Atrial | Measured log NT-proBNP, 9,784 target patients | 14.2% |
| Shapley share | ResNet1D-SE band-limited | G→M | Overall | Demographics | Measured log NT-proBNP, 9,784 target patients | −2.1% |
| Shapley share | ResNet1D-SE band-limited | G→M | Overall | Depolarisation | Measured log NT-proBNP, 9,784 target patients | 17.3% |
| Shapley share | ResNet1D-SE band-limited | G→M | Overall | Rate rhythm | Measured log NT-proBNP, 9,784 target patients | 21.2% |
| Shapley share | ResNet1D-SE band-limited | G→M | Overall | QRS–T geometry, repolarisation | Measured log NT-proBNP, 9,784 target patients | 39.0% |
| Shapley share | ResNet1D-SE band-limited | G→M | Overall | Right heart | Measured log NT-proBNP, 9,784 target patients | 10.4% |
| Shapley share | ResNet1D-SE band-limited | M→G | Overall | Atrial | Network estimate, 9,566 target patients | 12.0% |
| Shapley share | ResNet1D-SE band-limited | M→G | Overall | Demographics | Network estimate, 9,566 target patients | 2.0% |
| Shapley share | ResNet1D-SE band-limited | M→G | Overall | Depolarisation | Network estimate, 9,566 target patients | 17.4% |
| Shapley share | ResNet1D-SE band-limited | M→G | Overall | Rate rhythm | Network estimate, 9,566 target patients | 17.5% |
| Shapley share | ResNet1D-SE band-limited | M→G | Overall | QRS–T geometry, repolarisation | Network estimate, 9,566 target patients | 37.8% |
| Shapley share | ResNet1D-SE band-limited | M→G | Overall | Right heart | Network estimate, 9,566 target patients | 13.3% |
| Shapley share | ResNet1D-SE band-limited | M→G | Overall | Atrial | Measured log NT-proBNP, 9,566 target patients | 14.6% |
| Shapley share | ResNet1D-SE band-limited | M→G | Overall | Demographics | Measured log NT-proBNP, 9,566 target patients | 2.4% |
| Shapley share | ResNet1D-SE band-limited | M→G | Overall | Depolarisation | Measured log NT-proBNP, 9,566 target patients | 17.7% |
| Shapley share | ResNet1D-SE band-limited | M→G | Overall | Rate rhythm | Measured log NT-proBNP, 9,566 target patients | 16.6% |
| Shapley share | ResNet1D-SE band-limited | M→G | Overall | QRS–T geometry, repolarisation | Measured log NT-proBNP, 9,566 target patients | 36.8% |
| Shapley share | ResNet1D-SE band-limited | M→G | Overall | Right heart | Measured log NT-proBNP, 9,566 target patients | 11.8% |
| Shapley share | ResNet1D-SE raw | G→M | Overall | Atrial | Network estimate, 9,784 target patients | 12.9% |
| Shapley share | ResNet1D-SE raw | G→M | Overall | Demographics | Network estimate, 9,784 target patients | 1.0% |
| Shapley share | ResNet1D-SE raw | G→M | Overall | Depolarisation | Network estimate, 9,784 target patients | 18.9% |
| Shapley share | ResNet1D-SE raw | G→M | Overall | Rate rhythm | Network estimate, 9,784 target patients | 17.7% |
| Shapley share | ResNet1D-SE raw | G→M | Overall | QRS–T geometry, repolarisation | Network estimate, 9,784 target patients | 40.4% |
| Shapley share | ResNet1D-SE raw | G→M | Overall | Right heart | Network estimate, 9,784 target patients | 9.1% |
| Shapley share | ResNet1D-SE raw | G→M | Overall | Atrial | Measured log NT-proBNP, 9,784 target patients | 14.2% |
| Shapley share | ResNet1D-SE raw | G→M | Overall | Demographics | Measured log NT-proBNP, 9,784 target patients | −2.1% |
| Shapley share | ResNet1D-SE raw | G→M | Overall | Depolarisation | Measured log NT-proBNP, 9,784 target patients | 17.3% |
| Shapley share | ResNet1D-SE raw | G→M | Overall | Rate rhythm | Measured log NT-proBNP, 9,784 target patients | 21.2% |
| Shapley share | ResNet1D-SE raw | G→M | Overall | QRS–T geometry, repolarisation | Measured log NT-proBNP, 9,784 target patients | 39.0% |
| Shapley share | ResNet1D-SE raw | G→M | Overall | Right heart | Measured log NT-proBNP, 9,784 target patients | 10.4% |

| Analysis | Configuration | Direction | Cohort | Group or endpoint | Features or model | n, share, $R^2$ or $\Delta R^2$ [95% CI] |
|---|---|---|---|---|---|---|
| Shapley share | ResNet1D-SE raw | M→G | Overall | Atrial | Network estimate, 9,566 target patients | 11.8% |
| Shapley share | ResNet1D-SE raw | M→G | Overall | Demographics | Network estimate, 9,566 target patients | 1.4% |
| Shapley share | ResNet1D-SE raw | M→G | Overall | Depolarisation | Network estimate, 9,566 target patients | 18.4% |
| Shapley share | ResNet1D-SE raw | M→G | Overall | Rate rhythm | Network estimate, 9,566 target patients | 17.7% |
| Shapley share | ResNet1D-SE raw | M→G | Overall | QRS–T geometry, repolarisation | Network estimate, 9,566 target patients | 37.9% |
| Shapley share | ResNet1D-SE raw | M→G | Overall | Right heart | Network estimate, 9,566 target patients | 12.8% |
| Shapley share | ResNet1D-SE raw | M→G | Overall | Atrial | Measured log NT-proBNP, 9,566 target patients | 14.6% |
| Shapley share | ResNet1D-SE raw | M→G | Overall | Demographics | Measured log NT-proBNP, 9,566 target patients | 2.4% |
| Shapley share | ResNet1D-SE raw | M→G | Overall | Depolarisation | Measured log NT-proBNP, 9,566 target patients | 17.7% |
| Shapley share | ResNet1D-SE raw | M→G | Overall | Rate rhythm | Measured log NT-proBNP, 9,566 target patients | 16.6% |
| Shapley share | ResNet1D-SE raw | M→G | Overall | QRS–T geometry, repolarisation | Measured log NT-proBNP, 9,566 target patients | 36.8% |
| Shapley share | ResNet1D-SE raw | M→G | Overall | Right heart | Measured log NT-proBNP, 9,566 target patients | 11.8% |
| Shapley share | InceptionTime1D raw | G→M | Overall | Atrial | Network estimate, 9,784 target patients | 12.7% |
| Shapley share | InceptionTime1D raw | G→M | Overall | Demographics | Network estimate, 9,784 target patients | 1.5% |
| Shapley share | InceptionTime1D raw | G→M | Overall | Depolarisation | Network estimate, 9,784 target patients | 19.9% |
| Shapley share | InceptionTime1D raw | G→M | Overall | Rate rhythm | Network estimate, 9,784 target patients | 19.7% |
| Shapley share | InceptionTime1D raw | G→M | Overall | QRS–T geometry, repolarisation | Network estimate, 9,784 target patients | 38.4% |
| Shapley share | InceptionTime1D raw | G→M | Overall | Right heart | Network estimate, 9,784 target patients | 7.8% |
| Shapley share | InceptionTime1D raw | G→M | Overall | Atrial | Measured log NT-proBNP, 9,784 target patients | 14.2% |
| Shapley share | InceptionTime1D raw | G→M | Overall | Demographics | Measured log NT-proBNP, 9,784 target patients | −2.1% |
| Shapley share | InceptionTime1D raw | G→M | Overall | Depolarisation | Measured log NT-proBNP, 9,784 target patients | 17.3% |
| Shapley share | InceptionTime1D raw | G→M | Overall | Rate rhythm | Measured log NT-proBNP, 9,784 target patients | 21.2% |
| Shapley share | InceptionTime1D raw | G→M | Overall | QRS–T geometry, repolarisation | Measured log NT-proBNP, 9,784 target patients | 39.0% |
| Shapley share | InceptionTime1D raw | G→M | Overall | Right heart | Measured log NT-proBNP, 9,784 target patients | 10.4% |
| Shapley share | InceptionTime1D raw | M→G | Overall | Atrial | Network estimate, 9,566 target patients | 11.7% |
| Shapley share | InceptionTime1D raw | M→G | Overall | Demographics | Network estimate, 9,566 target patients | 1.9% |
| Shapley share | InceptionTime1D raw | M→G | Overall | Depolarisation | Network estimate, 9,566 target patients | 18.5% |
| Shapley share | InceptionTime1D raw | M→G | Overall | Rate rhythm | Network estimate, 9,566 target patients | 17.8% |
| Shapley share | InceptionTime1D raw | M→G | Overall | QRS–T geometry, repolarisation | Network estimate, 9,566 target patients | 37.6% |
| Shapley share | InceptionTime1D raw | M→G | Overall | Right heart | Network estimate, 9,566 target patients | 12.6% |
| Shapley share | InceptionTime1D raw | M→G | Overall | Atrial | Measured log NT-proBNP, 9,566 target patients | 14.6% |
| Shapley share | InceptionTime1D raw | M→G | Overall | Demographics | Measured log NT-proBNP, 9,566 target patients | 2.4% |
| Shapley share | InceptionTime1D raw | M→G | Overall | Depolarisation | Measured log NT-proBNP, 9,566 target patients | 17.7% |
| Shapley share | InceptionTime1D raw | M→G | Overall | Rate rhythm | Measured log NT-proBNP, 9,566 target patients | 16.6% |
| Shapley share | InceptionTime1D raw | M→G | Overall | QRS–T geometry, repolarisation | Measured log NT-proBNP, 9,566 target patients | 36.8% |
| Shapley share | InceptionTime1D raw | M→G | Overall | Right heart | Measured log NT-proBNP, 9,566 target patients | 11.8% |
| Shapley share | InceptionTime1D band-limited | G→M | Overall | Atrial | Network estimate, 9,784 target patients | 13.0% |
| Shapley share | InceptionTime1D band-limited | G→M | Overall | Demographics | Network estimate, 9,784 target patients | 1.6% |
| Shapley share | InceptionTime1D band-limited | G→M | Overall | Depolarisation | Network estimate, 9,784 target patients | 20.2% |
| Shapley share | InceptionTime1D band-limited | G→M | Overall | Rate rhythm | Network estimate, 9,784 target patients | 17.5% |
| Shapley share | InceptionTime1D band-limited | G→M | Overall | QRS–T geometry, repolarisation | Network estimate, 9,784 target patients | 39.2% |
| Shapley share | InceptionTime1D band-limited | G→M | Overall | Right heart | Network estimate, 9,784 target patients | 8.5% |
| Shapley share | InceptionTime1D band-limited | G→M | Overall | Atrial | Measured log NT-proBNP, 9,784 target patients | 14.2% |
| Shapley share | InceptionTime1D band-limited | G→M | Overall | Demographics | Measured log NT-proBNP, 9,784 target patients | −2.1% |
| Shapley share | InceptionTime1D band-limited | G→M | Overall | Depolarisation | Measured log NT-proBNP, 9,784 target patients | 17.3% |
| Shapley share | InceptionTime1D band-limited | G→M | Overall | Rate rhythm | Measured log NT-proBNP, 9,784 target patients | 21.2% |
| Shapley share | InceptionTime1D band-limited | G→M | Overall | QRS–T geometry, repolarisation | Measured log NT-proBNP, 9,784 target patients | 39.0% |

| Analysis | Configuration | Direction | Cohort | Group or endpoint | Features or model | n, share, $R^2$ or $\Delta R^2$ [95% CI] |
|---|---|---|---|---|---|---|
| Shapley share | InceptionTime1D band-limited | G→M | Overall | Right heart | Measured log NT-proBNP, 9,784 target patients | 10.4% |
| Shapley share | InceptionTime1D band-limited | M→G | Overall | Atrial | Network estimate, 9,566 target patients | 12.0% |
| Shapley share | InceptionTime1D band-limited | M→G | Overall | Demographics | Network estimate, 9,566 target patients | 1.8% |
| Shapley share | InceptionTime1D band-limited | M→G | Overall | Depolarisation | Network estimate, 9,566 target patients | 17.5% |
| Shapley share | InceptionTime1D band-limited | M→G | Overall | Rate rhythm | Network estimate, 9,566 target patients | 19.6% |
| Shapley share | InceptionTime1D band-limited | M→G | Overall | QRS–T geometry, repolarisation | Network estimate, 9,566 target patients | 36.7% |
| Shapley share | InceptionTime1D band-limited | M→G | Overall | Right heart | Network estimate, 9,566 target patients | 12.4% |
| Shapley share | InceptionTime1D band-limited | M→G | Overall | Atrial | Measured log NT-proBNP, 9,566 target patients | 14.6% |
| Shapley share | InceptionTime1D band-limited | M→G | Overall | Demographics | Measured log NT-proBNP, 9,566 target patients | 2.4% |
| Shapley share | InceptionTime1D band-limited | M→G | Overall | Depolarisation | Measured log NT-proBNP, 9,566 target patients | 17.7% |
| Shapley share | InceptionTime1D band-limited | M→G | Overall | Rate rhythm | Measured log NT-proBNP, 9,566 target patients | 16.6% |
| Shapley share | InceptionTime1D band-limited | M→G | Overall | QRS–T geometry, repolarisation | Measured log NT-proBNP, 9,566 target patients | 36.8% |
| Shapley share | InceptionTime1D band-limited | M→G | Overall | Right heart | Measured log NT-proBNP, 9,566 target patients | 11.8% |
| Features → network | ResNet1D-SE band-limited | G→M | Overall | log NT-proBNP | Ridge, 10,437 target patients | 0.580 |
| Features → network | ResNet1D-SE band-limited | G→M | Overall | log NT-proBNP | HGB, 10,437 target patients | 0.735 |
| Features → network | ResNet1D-SE band-limited | G→M | Overall | SPAP | Ridge, 10,437 target patients | 0.423 |
| Features → network | ResNet1D-SE band-limited | G→M | Overall | SPAP | HGB, 10,437 target patients | 0.668 |
| Features → network | ResNet1D-SE band-limited | G→M | Preserved EF | log NT-proBNP | Ridge, 7,881 target patients | 0.410 |
| Features → network | ResNet1D-SE band-limited | G→M | Preserved EF | log NT-proBNP | HGB, 7,881 target patients | 0.611 |
| Features → network | ResNet1D-SE band-limited | G→M | Preserved EF | SPAP | Ridge, 7,881 target patients | 0.353 |
| Features → network | ResNet1D-SE band-limited | G→M | Preserved EF | SPAP | HGB, 7,881 target patients | 0.662 |
| Features → network | ResNet1D-SE band-limited | M→G | Overall | log NT-proBNP | Ridge, 10,491 target patients | 0.581 |
| Features → network | ResNet1D-SE band-limited | M→G | Overall | log NT-proBNP | HGB, 10,491 target patients | 0.738 |
| Features → network | ResNet1D-SE band-limited | M→G | Overall | SPAP | Ridge, 10,491 target patients | 0.343 |
| Features → network | ResNet1D-SE band-limited | M→G | Overall | SPAP | HGB, 10,491 target patients | 0.663 |
| Features → network | ResNet1D-SE band-limited | M→G | Preserved EF | log NT-proBNP | Ridge, 8,691 target patients | 0.456 |
| Features → network | ResNet1D-SE band-limited | M→G | Preserved EF | log NT-proBNP | HGB, 8,691 target patients | 0.645 |
| Features → network | ResNet1D-SE band-limited | M→G | Preserved EF | SPAP | Ridge, 8,691 target patients | 0.246 |
| Features → network | ResNet1D-SE band-limited | M→G | Preserved EF | SPAP | HGB, 8,691 target patients | 0.637 |
| Features → network | ResNet1D-SE raw | G→M | Overall | log NT-proBNP | Ridge, 10,437 target patients | 0.555 |
| Features → network | ResNet1D-SE raw | G→M | Overall | log NT-proBNP | HGB, 10,437 target patients | 0.718 |
| Features → network | ResNet1D-SE raw | G→M | Overall | SPAP | Ridge, 10,437 target patients | 0.393 |
| Features → network | ResNet1D-SE raw | G→M | Overall | SPAP | HGB, 10,437 target patients | 0.648 |
| Features → network | ResNet1D-SE raw | G→M | Preserved EF | log NT-proBNP | Ridge, 7,881 target patients | 0.471 |
| Features → network | ResNet1D-SE raw | G→M | Preserved EF | log NT-proBNP | HGB, 7,881 target patients | 0.658 |
| Features → network | ResNet1D-SE raw | G→M | Preserved EF | SPAP | Ridge, 7,881 target patients | 0.361 |
| Features → network | ResNet1D-SE raw | G→M | Preserved EF | SPAP | HGB, 7,881 target patients | 0.676 |
| Features → network | ResNet1D-SE raw | M→G | Overall | log NT-proBNP | Ridge, 10,491 target patients | 0.619 |
| Features → network | ResNet1D-SE raw | M→G | Overall | log NT-proBNP | HGB, 10,491 target patients | 0.764 |
| Features → network | ResNet1D-SE raw | M→G | Overall | SPAP | Ridge, 10,491 target patients | 0.345 |
| Features → network | ResNet1D-SE raw | M→G | Overall | SPAP | HGB, 10,491 target patients | 0.678 |
| Features → network | ResNet1D-SE raw | M→G | Preserved EF | log NT-proBNP | Ridge, 8,691 target patients | 0.484 |
| Features → network | ResNet1D-SE raw | M→G | Preserved EF | log NT-proBNP | HGB, 8,691 target patients | 0.668 |
| Features → network | ResNet1D-SE raw | M→G | Preserved EF | SPAP | Ridge, 8,691 target patients | 0.253 |
| Features → network | ResNet1D-SE raw | M→G | Preserved EF | SPAP | HGB, 8,691 target patients | 0.656 |
| Features → network | InceptionTime1D raw | G→M | Overall | log NT-proBNP | Ridge, 10,437 target patients | 0.606 |
| Features → network | InceptionTime1D raw | G→M | Overall | log NT-proBNP | HGB, 10,437 target patients | 0.753 |
| Features → network | InceptionTime1D raw | G→M | Overall | SPAP | Ridge, 10,437 target patients | 0.406 |
| Features → network | InceptionTime1D raw | G→M | Overall | SPAP | HGB, 10,437 target patients | 0.657 |
| Features → network | InceptionTime1D raw | G→M | Preserved EF | log NT-proBNP | Ridge, 7,881 target patients | 0.478 |
| Features → network | InceptionTime1D raw | G→M | Preserved EF | log NT-proBNP | HGB, 7,881 target patients | 0.668 |
| Features → network | InceptionTime1D raw | G→M | Preserved EF | SPAP | Ridge, 7,881 target patients | 0.348 |

| Analysis | Configuration | Direction | Cohort | Group or endpoint | Features or model | n, share, $R^2$ or $\Delta R^2$ [95% CI] |
|---|---|---|---|---|---|---|
| Features → network | InceptionTime1D raw | G→M | Preserved EF | SPAP | HGB, 7,881 target patients | 0.648 |
| Features → network | InceptionTime1D raw | M→G | Overall | log NT-proBNP | Ridge, 10,491 target patients | 0.609 |
| Features → network | InceptionTime1D raw | M→G | Overall | log NT-proBNP | HGB, 10,491 target patients | 0.770 |
| Features → network | InceptionTime1D raw | M→G | Overall | SPAP | Ridge, 10,491 target patients | 0.371 |
| Features → network | InceptionTime1D raw | M→G | Overall | SPAP | HGB, 10,491 target patients | 0.690 |
| Features → network | InceptionTime1D raw | M→G | Preserved EF | log NT-proBNP | Ridge, 8,691 target patients | 0.491 |
| Features → network | InceptionTime1D raw | M→G | Preserved EF | log NT-proBNP | HGB, 8,691 target patients | 0.685 |
| Features → network | InceptionTime1D raw | M→G | Preserved EF | SPAP | Ridge, 8,691 target patients | 0.252 |
| Features → network | InceptionTime1D raw | M→G | Preserved EF | SPAP | HGB, 8,691 target patients | 0.661 |
| Features → network | InceptionTime1D band-limited | G→M | Overall | log NT-proBNP | Ridge, 10,437 target patients | 0.579 |
| Features → network | InceptionTime1D band-limited | G→M | Overall | log NT-proBNP | HGB, 10,437 target patients | 0.730 |
| Features → network | InceptionTime1D band-limited | G→M | Overall | SPAP | Ridge, 10,437 target patients | 0.405 |
| Features → network | InceptionTime1D band-limited | G→M | Overall | SPAP | HGB, 10,437 target patients | 0.646 |
| Features → network | InceptionTime1D band-limited | G→M | Preserved EF | log NT-proBNP | Ridge, 7,881 target patients | 0.460 |
| Features → network | InceptionTime1D band-limited | G→M | Preserved EF | log NT-proBNP | HGB, 7,881 target patients | 0.680 |
| Features → network | InceptionTime1D band-limited | G→M | Preserved EF | SPAP | Ridge, 7,881 target patients | 0.372 |
| Features → network | InceptionTime1D band-limited | G→M | Preserved EF | SPAP | HGB, 7,881 target patients | 0.674 |
| Features → network | InceptionTime1D band-limited | M→G | Overall | log NT-proBNP | Ridge, 10,491 target patients | 0.591 |
| Features → network | InceptionTime1D band-limited | M→G | Overall | log NT-proBNP | HGB, 10,491 target patients | 0.754 |
| Features → network | InceptionTime1D band-limited | M→G | Overall | SPAP | Ridge, 10,491 target patients | 0.346 |
| Features → network | InceptionTime1D band-limited | M→G | Overall | SPAP | HGB, 10,491 target patients | 0.676 |
| Features → network | InceptionTime1D band-limited | M→G | Preserved EF | log NT-proBNP | Ridge, 8,691 target patients | 0.465 |
| Features → network | InceptionTime1D band-limited | M→G | Preserved EF | log NT-proBNP | HGB, 8,691 target patients | 0.672 |
| Features → network | InceptionTime1D band-limited | M→G | Preserved EF | SPAP | Ridge, 8,691 target patients | 0.260 |
| Features → network | InceptionTime1D band-limited | M→G | Preserved EF | SPAP | HGB, 8,691 target patients | 0.646 |
| Increment in $R^2$ | ResNet1D-SE band-limited | G→M | Overall | log NT-proBNP | Add network to features, 9,784 target patients | +0.2244 [+0.2092, +0.2421] |
| Increment in $R^2$ | ResNet1D-SE band-limited | G→M | Overall | log NT-proBNP | Add features to network, 9,784 target patients | +0.0009 [−0.0027, +0.0043] |
| Increment in $R^2$ | ResNet1D-SE band-limited | G→M | Overall | SPAP | Add network to features, 10,437 target patients | +0.2162 [+0.1954, +0.2366] |
| Increment in $R^2$ | ResNet1D-SE band-limited | G→M | Overall | SPAP | Add features to network, 10,437 target patients | −0.0023 [−0.0059, +0.0015] |
| Increment in $R^2$ | ResNet1D-SE band-limited | G→M | Preserved EF | log NT-proBNP | Add network to features, 7,330 target patients | +0.2492 [+0.2303, +0.2700] |
| Increment in $R^2$ | ResNet1D-SE band-limited | G→M | Preserved EF | log NT-proBNP | Add features to network, 7,330 target patients | +0.0012 [−0.0036, +0.0059] |
| Increment in $R^2$ | ResNet1D-SE band-limited | G→M | Preserved EF | SPAP | Add network to features, 7,881 target patients | +0.2633 [+0.2297, +0.2990] |
| Increment in $R^2$ | ResNet1D-SE band-limited | G→M | Preserved EF | SPAP | Add features to network, 7,881 target patients | −0.0074 [−0.0134, −0.0019] |
| Increment in $R^2$ | ResNet1D-SE band-limited | M→G | Overall | log NT-proBNP | Add network to features, 9,566 target patients | +0.2450 [+0.2316, +0.2586] |
| Increment in $R^2$ | ResNet1D-SE band-limited | M→G | Overall | log NT-proBNP | Add features to network, 9,566 target patients | +0.0011 [−0.0011, +0.0033] |
| Increment in $R^2$ | ResNet1D-SE band-limited | M→G | Overall | SPAP | Add network to features, 10,491 target patients | +0.2574 [+0.2308, +0.2853] |
| Increment in $R^2$ | ResNet1D-SE band-limited | M→G | Overall | SPAP | Add features to network, 10,491 target patients | +0.0041 [−0.0002, +0.0080] |
| Increment in $R^2$ | ResNet1D-SE band-limited | M→G | Preserved EF | log NT-proBNP | Add network to features, 7,790 target patients | +0.2553 [+0.2386, +0.2720] |
| Increment in $R^2$ | ResNet1D-SE band-limited | M→G | Preserved EF | log NT-proBNP | Add features to network, 7,790 target patients | +0.0005 [−0.0036, +0.0041] |
| Increment in $R^2$ | ResNet1D-SE band-limited | M→G | Preserved EF | SPAP | Add network to features, 8,691 target patients | +0.3003 [+0.2552, +0.3544] |
| Increment in $R^2$ | ResNet1D-SE band-limited | M→G | Preserved EF | SPAP | Add features to network, 8,691 target patients | +0.0073 [+0.0010, +0.0139] |
| Increment in $R^2$ | ResNet1D-SE raw | G→M | Overall | log NT-proBNP | Add network to features, 9,784 target patients | +0.2294 |
| Increment in $R^2$ | ResNet1D-SE raw | G→M | Overall | log NT-proBNP | Add features to network, 9,784 target patients | −0.0016 |
| Increment in $R^2$ | ResNet1D-SE raw | G→M | Overall | SPAP | Add network to features, 10,437 target patients | +0.2127 |
| Increment in $R^2$ | ResNet1D-SE raw | G→M | Overall | SPAP | Add features to network, 10,437 target patients | −0.0010 |
| Increment in $R^2$ | ResNet1D-SE raw | G→M | Preserved EF | log NT-proBNP | Add network to features, 7,330 target patients | +0.2307 |
| Increment in $R^2$ | ResNet1D-SE raw | G→M | Preserved EF | log NT-proBNP | Add features to network, 7,330 target patients | +0.0003 |
| Increment in $R^2$ | ResNet1D-SE raw | G→M | Preserved EF | SPAP | Add network to features, 7,881 target patients | +0.2598 |
| Increment in $R^2$ | ResNet1D-SE raw | G→M | Preserved EF | SPAP | Add features to network, 7,881 target patients | −0.0059 |
| Increment in $R^2$ | ResNet1D-SE raw | M→G | Overall | log NT-proBNP | Add network to features, 9,566 target patients | +0.2190 |
| Increment in $R^2$ | ResNet1D-SE raw | M→G | Overall | log NT-proBNP | Add features to network, 9,566 target patients | +0.0046 |
| Increment in $R^2$ | ResNet1D-SE raw | M→G | Overall | SPAP | Add network to features, 10,491 target patients | +0.2452 |
| Increment in $R^2$ | ResNet1D-SE raw | M→G | Overall | SPAP | Add features to network, 10,491 target patients | +0.0074 |

| Analysis | Configuration | Direction | Cohort | Group or endpoint | Features or model | n, share, $R^2$ or $\Delta R^2$ [95% CI] |
|---|---|---|---|---|---|---|
| Increment in $R^2$ | ResNet1D-SE raw | M→G | Preserved EF | log NT-proBNP | Add network to features, 7,790 target patients | +0.2233 |
| Increment in $R^2$ | ResNet1D-SE raw | M→G | Preserved EF | log NT-proBNP | Add features to network, 7,790 target patients | +0.0044 |
| Increment in $R^2$ | ResNet1D-SE raw | M→G | Preserved EF | SPAP | Add network to features, 8,691 target patients | +0.2829 |
| Increment in $R^2$ | ResNet1D-SE raw | M→G | Preserved EF | SPAP | Add features to network, 8,691 target patients | +0.0130 |
| Increment in $R^2$ | InceptionTime1D raw | G→M | Overall | log NT-proBNP | Add network to features, 9,784 target patients | +0.2163 |
| Increment in $R^2$ | InceptionTime1D raw | G→M | Overall | log NT-proBNP | Add features to network, 9,784 target patients | −0.0014 |
| Increment in $R^2$ | InceptionTime1D raw | G→M | Overall | SPAP | Add network to features, 10,437 target patients | +0.2149 |
| Increment in $R^2$ | InceptionTime1D raw | G→M | Overall | SPAP | Add features to network, 10,437 target patients | −0.0057 |
| Increment in $R^2$ | InceptionTime1D raw | G→M | Preserved EF | log NT-proBNP | Add network to features, 7,330 target patients | +0.2345 |
| Increment in $R^2$ | InceptionTime1D raw | G→M | Preserved EF | log NT-proBNP | Add features to network, 7,330 target patients | −0.0019 |
| Increment in $R^2$ | InceptionTime1D raw | G→M | Preserved EF | SPAP | Add network to features, 7,881 target patients | +0.2628 |
| Increment in $R^2$ | InceptionTime1D raw | G→M | Preserved EF | SPAP | Add features to network, 7,881 target patients | −0.0098 |
| Increment in $R^2$ | InceptionTime1D raw | M→G | Overall | log NT-proBNP | Add network to features, 9,566 target patients | +0.2239 |
| Increment in $R^2$ | InceptionTime1D raw | M→G | Overall | log NT-proBNP | Add features to network, 9,566 target patients | +0.0036 |
| Increment in $R^2$ | InceptionTime1D raw | M→G | Overall | SPAP | Add network to features, 10,491 target patients | +0.2446 |
| Increment in $R^2$ | InceptionTime1D raw | M→G | Overall | SPAP | Add features to network, 10,491 target patients | +0.0030 |
| Increment in $R^2$ | InceptionTime1D raw | M→G | Preserved EF | log NT-proBNP | Add network to features, 7,790 target patients | +0.2261 |
| Increment in $R^2$ | InceptionTime1D raw | M→G | Preserved EF | log NT-proBNP | Add features to network, 7,790 target patients | +0.0000 |
| Increment in $R^2$ | InceptionTime1D raw | M→G | Preserved EF | SPAP | Add network to features, 8,691 target patients | +0.2883 |
| Increment in $R^2$ | InceptionTime1D raw | M→G | Preserved EF | SPAP | Add features to network, 8,691 target patients | +0.0077 |
| Increment in $R^2$ | InceptionTime1D band-limited | G→M | Overall | log NT-proBNP | Add network to features, 9,784 target patients | +0.2274 |
| Increment in $R^2$ | InceptionTime1D band-limited | G→M | Overall | log NT-proBNP | Add features to network, 9,784 target patients | −0.0016 |
| Increment in $R^2$ | InceptionTime1D band-limited | G→M | Overall | SPAP | Add network to features, 10,437 target patients | +0.2128 |
| Increment in $R^2$ | InceptionTime1D band-limited | G→M | Overall | SPAP | Add features to network, 10,437 target patients | −0.0038 |
| Increment in $R^2$ | InceptionTime1D band-limited | G→M | Preserved EF | log NT-proBNP | Add network to features, 7,330 target patients | +0.2286 |
| Increment in $R^2$ | InceptionTime1D band-limited | G→M | Preserved EF | log NT-proBNP | Add features to network, 7,330 target patients | −0.0101 |
| Increment in $R^2$ | InceptionTime1D band-limited | G→M | Preserved EF | SPAP | Add network to features, 7,881 target patients | +0.2567 |
| Increment in $R^2$ | InceptionTime1D band-limited | G→M | Preserved EF | SPAP | Add features to network, 7,881 target patients | −0.0121 |
| Increment in $R^2$ | InceptionTime1D band-limited | M→G | Overall | log NT-proBNP | Add network to features, 9,566 target patients | +0.2398 |
| Increment in $R^2$ | InceptionTime1D band-limited | M→G | Overall | log NT-proBNP | Add features to network, 9,566 target patients | +0.0027 |
| Increment in $R^2$ | InceptionTime1D band-limited | M→G | Overall | SPAP | Add network to features, 10,491 target patients | +0.2492 |
| Increment in $R^2$ | InceptionTime1D band-limited | M→G | Overall | SPAP | Add features to network, 10,491 target patients | +0.0059 |
| Increment in $R^2$ | InceptionTime1D band-limited | M→G | Preserved EF | log NT-proBNP | Add network to features, 7,790 target patients | +0.2495 |
| Increment in $R^2$ | InceptionTime1D band-limited | M→G | Preserved EF | log NT-proBNP | Add features to network, 7,790 target patients | −0.0020 |
| Increment in $R^2$ | InceptionTime1D band-limited | M→G | Preserved EF | SPAP | Add network to features, 8,691 target patients | +0.2954 |
| Increment in $R^2$ | InceptionTime1D band-limited | M→G | Preserved EF | SPAP | Add features to network, 8,691 target patients | +0.0063 |

Shapley shares use label-available patients and held-out $R^2$. Feature-to-network models use the complete target cohorts. Paired CIs are for the band-limited ResNet1D-SE increments.

**Supplementary Table S17.** NT-proBNP cut-points, operating points and calibration.

| Analysis | Configuration | Direction | Cohort | Cut (pg/mL) or endpoint | Model or measure | Target n | Estimate [95% CI] |
|---|---|---|---|---|---|---|---|
| AUROC | ResNet1D-SE band-limited | G→M | Overall | ≥125 | DL | 10,437 | 0.871 [0.864, 0.878] |
| AUROC | ResNet1D-SE band-limited | G→M | Overall | ≥125 | Standard ECG | 10,437 | 0.748 [0.737, 0.758] |
| AUROC | ResNet1D-SE band-limited | G→M | Overall | ≥125 | Age–sex | 10,437 | 0.586 [0.575, 0.598] |
| AUROC | ResNet1D-SE band-limited | G→M | Overall | ≥125 | DL − Standard ECG | 10,437 | +0.123 [+0.114, +0.132] |
| AUROC | ResNet1D-SE band-limited | G→M | Overall | ≥300 | DL | 10,437 | 0.887 [0.881, 0.894] |
| AUROC | ResNet1D-SE band-limited | G→M | Overall | ≥300 | Standard ECG | 10,437 | 0.759 [0.749, 0.768] |
| AUROC | ResNet1D-SE band-limited | G→M | Overall | ≥300 | Age–sex | 10,437 | 0.542 [0.531, 0.554] |
| AUROC | ResNet1D-SE band-limited | G→M | Overall | ≥300 | DL − Standard ECG | 10,437 | +0.128 [+0.120, +0.137] |
| AUROC | ResNet1D-SE band-limited | G→M | Preserved EF | ≥125 | DL | 7,881 | 0.824 [0.815, 0.833] |

| Analysis | Configuration | Direction | Cohort | Cut (pg/mL) or endpoint | Model or measure | Target n | Estimate [95% CI] |
|---|---|---|---|---|---|---|---|
| AUROC | ResNet1D-SE band-limited | G→M | Preserved EF | ≥125 | Standard ECG | 7,881 | 0.703 [0.692, 0.715] |
| AUROC | ResNet1D-SE band-limited | G→M | Preserved EF | ≥125 | Age–sex | 7,881 | 0.616 [0.603, 0.628] |
| AUROC | ResNet1D-SE band-limited | G→M | Preserved EF | ≥125 | DL − Standard ECG | 7,881 | +0.121 [+0.109, +0.133] |
| AUROC | ResNet1D-SE band-limited | G→M | Preserved EF | ≥300 | DL | 7,881 | 0.841 [0.833, 0.850] |
| AUROC | ResNet1D-SE band-limited | G→M | Preserved EF | ≥300 | Standard ECG | 7,881 | 0.703 [0.692, 0.714] |
| AUROC | ResNet1D-SE band-limited | G→M | Preserved EF | ≥300 | Age–sex | 7,881 | 0.574 [0.561, 0.587] |
| AUROC | ResNet1D-SE band-limited | G→M | Preserved EF | ≥300 | DL − Standard ECG | 7,881 | +0.138 [+0.127, +0.149] |
| AUROC | ResNet1D-SE band-limited | G→M | Preserved EF | ≥220 (sinus) | DL | 6,917 | 0.825 [0.816, 0.834] |
| AUROC | ResNet1D-SE band-limited | G→M | Preserved EF | ≥220 (sinus) | Standard ECG | 6,917 | 0.687 [0.676, 0.699] |
| AUROC | ResNet1D-SE band-limited | G→M | Preserved EF | ≥220 (sinus) | Age–sex | 6,917 | 0.560 [0.547, 0.573] |
| AUROC | ResNet1D-SE band-limited | G→M | Preserved EF | ≥220 (sinus) | DL − Standard ECG | 6,917 | +0.138 [+0.126, +0.150] |
| AUROC | ResNet1D-SE band-limited | M→G | Overall | ≥125 | DL | 10,491 | 0.831 [0.824, 0.839] |
| AUROC | ResNet1D-SE band-limited | M→G | Overall | ≥125 | Standard ECG | 10,491 | 0.685 [0.675, 0.695] |
| AUROC | ResNet1D-SE band-limited | M→G | Overall | ≥125 | Age–sex | 10,491 | 0.606 [0.596, 0.617] |
| AUROC | ResNet1D-SE band-limited | M→G | Overall | ≥125 | DL − Standard ECG | 10,491 | +0.146 [+0.136, +0.155] |
| AUROC | ResNet1D-SE band-limited | M→G | Overall | ≥300 | DL | 10,491 | 0.873 [0.866, 0.880] |
| AUROC | ResNet1D-SE band-limited | M→G | Overall | ≥300 | Standard ECG | 10,491 | 0.730 [0.720, 0.740] |
| AUROC | ResNet1D-SE band-limited | M→G | Overall | ≥300 | Age–sex | 10,491 | 0.577 [0.567, 0.588] |
| AUROC | ResNet1D-SE band-limited | M→G | Overall | ≥300 | DL − Standard ECG | 10,491 | +0.143 [+0.134, +0.152] |
| AUROC | ResNet1D-SE band-limited | M→G | Preserved EF | ≥125 | DL | 8,691 | 0.788 [0.779, 0.797] |
| AUROC | ResNet1D-SE band-limited | M→G | Preserved EF | ≥125 | Standard ECG | 8,691 | 0.647 [0.636, 0.659] |
| AUROC | ResNet1D-SE band-limited | M→G | Preserved EF | ≥125 | Age–sex | 8,691 | 0.636 [0.624, 0.648] |
| AUROC | ResNet1D-SE band-limited | M→G | Preserved EF | ≥125 | DL − Standard ECG | 8,691 | +0.141 [+0.130, +0.152] |
| AUROC | ResNet1D-SE band-limited | M→G | Preserved EF | ≥300 | DL | 8,691 | 0.832 [0.822, 0.842] |
| AUROC | ResNet1D-SE band-limited | M→G | Preserved EF | ≥300 | Standard ECG | 8,691 | 0.682 [0.670, 0.694] |
| AUROC | ResNet1D-SE band-limited | M→G | Preserved EF | ≥300 | Age–sex | 8,691 | 0.615 [0.603, 0.628] |
| AUROC | ResNet1D-SE band-limited | M→G | Preserved EF | ≥300 | DL − Standard ECG | 8,691 | +0.150 [+0.138, +0.161] |
| AUROC | ResNet1D-SE band-limited | M→G | Preserved EF | ≥220 (sinus) | DL | 7,839 | 0.802 [0.793, 0.813] |
| AUROC | ResNet1D-SE band-limited | M→G | Preserved EF | ≥220 (sinus) | Standard ECG | 7,839 | 0.655 [0.642, 0.668] |
| AUROC | ResNet1D-SE band-limited | M→G | Preserved EF | ≥220 (sinus) | Age–sex | 7,839 | 0.612 [0.600, 0.626] |
| AUROC | ResNet1D-SE band-limited | M→G | Preserved EF | ≥220 (sinus) | DL − Standard ECG | 7,839 | +0.147 [+0.135, +0.160] |
| Operating point | ResNet1D-SE band-limited | G→M | Overall | ≥125, goal 90% | DL Sensitivity | 10,437 | 0.949 [0.944, 0.954] |
| Operating point | ResNet1D-SE band-limited | G→M | Overall | ≥125, goal 90% | DL Specificity | 10,437 | 0.394 [0.376, 0.413] |
| Operating point | ResNet1D-SE band-limited | G→M | Overall | ≥125, goal 90% | DL NPV | 10,437 | 0.726 [0.703, 0.749] |
| Operating point | ResNet1D-SE band-limited | G→M | Overall | ≥125, goal 90% | DL PPV | 10,437 | 0.822 [0.814, 0.830] |
| Operating point | ResNet1D-SE band-limited | G→M | Overall | ≥125, goal 90% | DL Fraction below threshold | 10,437 | 0.138 [0.131, 0.145] |
| Operating point | ResNet1D-SE band-limited | G→M | Overall | ≥125, goal 90% | DL Prevalence | 10,437 | 0.746 [0.738, 0.755] |
| Operating point | ResNet1D-SE band-limited | G→M | Overall | ≥125, goal 95% | DL Sensitivity | 10,437 | 0.979 [0.976, 0.982] |
| Operating point | ResNet1D-SE band-limited | G→M | Overall | ≥125, goal 95% | DL Specificity | 10,437 | 0.252 [0.235, 0.269] |
| Operating point | ResNet1D-SE band-limited | G→M | Overall | ≥125, goal 95% | DL NPV | 10,437 | 0.802 [0.776, 0.830] |
| Operating point | ResNet1D-SE band-limited | G→M | Overall | ≥125, goal 95% | DL PPV | 10,437 | 0.794 [0.786, 0.802] |
| Operating point | ResNet1D-SE band-limited | G→M | Overall | ≥125, goal 95% | DL Fraction below threshold | 10,437 | 0.080 [0.074, 0.085] |
| Operating point | ResNet1D-SE band-limited | G→M | Overall | ≥125, goal 95% | DL Prevalence | 10,437 | 0.746 [0.738, 0.755] |
| Operating point | ResNet1D-SE band-limited | G→M | Overall | ≥125, goal 90% | Standard ECG Sensitivity | 10,437 | 0.923 [0.916, 0.928] |
| Operating point | ResNet1D-SE band-limited | G→M | Overall | ≥125, goal 90% | Standard ECG Specificity | 10,437 | 0.234 [0.218, 0.251] |
| Operating point | ResNet1D-SE band-limited | G→M | Overall | ≥125, goal 90% | Standard ECG NPV | 10,437 | 0.507 [0.477, 0.537] |
| Operating point | ResNet1D-SE band-limited | G→M | Overall | ≥125, goal 90% | Standard ECG PPV | 10,437 | 0.780 [0.772, 0.789] |
| Operating point | ResNet1D-SE band-limited | G→M | Overall | ≥125, goal 90% | Standard ECG Fraction below threshold | 10,437 | 0.117 [0.111, 0.124] |
| Operating point | ResNet1D-SE band-limited | G→M | Overall | ≥125, goal 90% | Standard ECG Prevalence | 10,437 | 0.746 [0.738, 0.755] |
| Operating point | ResNet1D-SE band-limited | G→M | Overall | ≥125, goal 95% | Standard ECG Sensitivity | 10,437 | 0.958 [0.953, 0.962] |
| Operating point | ResNet1D-SE band-limited | G→M | Overall | ≥125, goal 95% | Standard ECG Specificity | 10,437 | 0.130 [0.117, 0.143] |
| Operating point | ResNet1D-SE band-limited | G→M | Overall | ≥125, goal 95% | Standard ECG NPV | 10,437 | 0.510 [0.472, 0.548] |
| Operating point | ResNet1D-SE band-limited | G→M | Overall | ≥125, goal 95% | Standard ECG PPV | 10,437 | 0.764 [0.756, 0.773] |

| Analysis | Configuration | Direction | Cohort | Cut (pg/mL) or endpoint | Model or measure | Target n | Estimate [95% CI] |
|---|---|---|---|---|---|---|---|
| Operating point | ResNet1D-SE band-limited | G→M | Overall | ≥125, goal 95% | Standard ECG Fraction below threshold | 10,437 | 0.064 [0.060, 0.069] |
| Operating point | ResNet1D-SE band-limited | G→M | Overall | ≥125, goal 95% | Standard ECG Prevalence | 10,437 | 0.746 [0.738, 0.755] |
| Operating point | ResNet1D-SE band-limited | G→M | Overall | ≥125, goal 90% | Age–sex Sensitivity | 10,437 | 0.871 [0.863, 0.878] |
| Operating point | ResNet1D-SE band-limited | G→M | Overall | ≥125, goal 90% | Age–sex Specificity | 10,437 | 0.142 [0.130, 0.155] |
| Operating point | ResNet1D-SE band-limited | G→M | Overall | ≥125, goal 90% | Age–sex NPV | 10,437 | 0.272 [0.249, 0.296] |
| Operating point | ResNet1D-SE band-limited | G→M | Overall | ≥125, goal 90% | Age–sex PPV | 10,437 | 0.749 [0.740, 0.758] |
| Operating point | ResNet1D-SE band-limited | G→M | Overall | ≥125, goal 90% | Age–sex Fraction below threshold | 10,437 | 0.133 [0.126, 0.139] |
| Operating point | ResNet1D-SE band-limited | G→M | Overall | ≥125, goal 90% | Age–sex Prevalence | 10,437 | 0.746 [0.738, 0.755] |
| Operating point | ResNet1D-SE band-limited | G→M | Overall | ≥125, goal 95% | Age–sex Sensitivity | 10,437 | 0.934 [0.928, 0.939] |
| Operating point | ResNet1D-SE band-limited | G→M | Overall | ≥125, goal 95% | Age–sex Specificity | 10,437 | 0.059 [0.050, 0.068] |
| Operating point | ResNet1D-SE band-limited | G→M | Overall | ≥125, goal 95% | Age–sex NPV | 10,437 | 0.231 [0.199, 0.263] |
| Operating point | ResNet1D-SE band-limited | G→M | Overall | ≥125, goal 95% | Age–sex PPV | 10,437 | 0.745 [0.736, 0.754] |
| Operating point | ResNet1D-SE band-limited | G→M | Overall | ≥125, goal 95% | Age–sex Fraction below threshold | 10,437 | 0.064 [0.060, 0.069] |
| Operating point | ResNet1D-SE band-limited | G→M | Overall | ≥125, goal 95% | Age–sex Prevalence | 10,437 | 0.746 [0.738, 0.755] |
| Operating point | ResNet1D-SE band-limited | G→M | Overall | ≥300, goal 90% | DL Sensitivity | 10,437 | 0.945 [0.938, 0.950] |
| Operating point | ResNet1D-SE band-limited | G→M | Overall | ≥300, goal 90% | DL Specificity | 10,437 | 0.493 [0.478, 0.509] |
| Operating point | ResNet1D-SE band-limited | G→M | Overall | ≥300, goal 90% | DL NPV | 10,437 | 0.864 [0.849, 0.877] |
| Operating point | ResNet1D-SE band-limited | G→M | Overall | ≥300, goal 90% | DL PPV | 10,437 | 0.724 [0.714, 0.733] |
| Operating point | ResNet1D-SE band-limited | G→M | Overall | ≥300, goal 90% | DL Fraction below threshold | 10,437 | 0.237 [0.230, 0.246] |
| Operating point | ResNet1D-SE band-limited | G→M | Overall | ≥300, goal 90% | DL Prevalence | 10,437 | 0.584 [0.574, 0.593] |
| Operating point | ResNet1D-SE band-limited | G→M | Overall | ≥300, goal 95% | DL Sensitivity | 10,437 | 0.975 [0.971, 0.979] |
| Operating point | ResNet1D-SE band-limited | G→M | Overall | ≥300, goal 95% | DL Specificity | 10,437 | 0.331 [0.317, 0.346] |
| Operating point | ResNet1D-SE band-limited | G→M | Overall | ≥300, goal 95% | DL NPV | 10,437 | 0.905 [0.890, 0.920] |
| Operating point | ResNet1D-SE band-limited | G→M | Overall | ≥300, goal 95% | DL PPV | 10,437 | 0.672 [0.662, 0.682] |
| Operating point | ResNet1D-SE band-limited | G→M | Overall | ≥300, goal 95% | DL Fraction below threshold | 10,437 | 0.152 [0.145, 0.159] |
| Operating point | ResNet1D-SE band-limited | G→M | Overall | ≥300, goal 95% | DL Prevalence | 10,437 | 0.584 [0.574, 0.593] |
| Operating point | ResNet1D-SE band-limited | G→M | Overall | ≥300, goal 90% | Standard ECG Sensitivity | 10,437 | 0.922 [0.915, 0.929] |
| Operating point | ResNet1D-SE band-limited | G→M | Overall | ≥300, goal 90% | Standard ECG Specificity | 10,437 | 0.267 [0.253, 0.280] |
| Operating point | ResNet1D-SE band-limited | G→M | Overall | ≥300, goal 90% | Standard ECG NPV | 10,437 | 0.710 [0.688, 0.732] |
| Operating point | ResNet1D-SE band-limited | G→M | Overall | ≥300, goal 90% | Standard ECG PPV | 10,437 | 0.639 [0.628, 0.649] |
| Operating point | ResNet1D-SE band-limited | G→M | Overall | ≥300, goal 90% | Standard ECG Fraction below threshold | 10,437 | 0.156 [0.149, 0.163] |
| Operating point | ResNet1D-SE band-limited | G→M | Overall | ≥300, goal 90% | Standard ECG Prevalence | 10,437 | 0.584 [0.574, 0.593] |
| Operating point | ResNet1D-SE band-limited | G→M | Overall | ≥300, goal 95% | Standard ECG Sensitivity | 10,437 | 0.954 [0.949, 0.959] |
| Operating point | ResNet1D-SE band-limited | G→M | Overall | ≥300, goal 95% | Standard ECG Specificity | 10,437 | 0.153 [0.142, 0.163] |
| Operating point | ResNet1D-SE band-limited | G→M | Overall | ≥300, goal 95% | Standard ECG NPV | 10,437 | 0.703 [0.674, 0.732] |
| Operating point | ResNet1D-SE band-limited | G→M | Overall | ≥300, goal 95% | Standard ECG PPV | 10,437 | 0.613 [0.602, 0.623] |
| Operating point | ResNet1D-SE band-limited | G→M | Overall | ≥300, goal 95% | Standard ECG Fraction below threshold | 10,437 | 0.090 [0.085, 0.095] |
| Operating point | ResNet1D-SE band-limited | G→M | Overall | ≥300, goal 95% | Standard ECG Prevalence | 10,437 | 0.584 [0.574, 0.593] |
| Operating point | ResNet1D-SE band-limited | G→M | Overall | ≥300, goal 90% | Age–sex Sensitivity | 10,437 | 0.871 [0.862, 0.879] |
| Operating point | ResNet1D-SE band-limited | G→M | Overall | ≥300, goal 90% | Age–sex Specificity | 10,437 | 0.107 [0.098, 0.116] |
| Operating point | ResNet1D-SE band-limited | G→M | Overall | ≥300, goal 90% | Age–sex NPV | 10,437 | 0.372 [0.345, 0.398] |
| Operating point | ResNet1D-SE band-limited | G→M | Overall | ≥300, goal 90% | Age–sex PPV | 10,437 | 0.578 [0.567, 0.588] |
| Operating point | ResNet1D-SE band-limited | G→M | Overall | ≥300, goal 90% | Age–sex Fraction below threshold | 10,437 | 0.120 [0.114, 0.127] |
| Operating point | ResNet1D-SE band-limited | G→M | Overall | ≥300, goal 90% | Age–sex Prevalence | 10,437 | 0.584 [0.574, 0.593] |
| Operating point | ResNet1D-SE band-limited | G→M | Overall | ≥300, goal 95% | Age–sex Sensitivity | 10,437 | 0.937 [0.931, 0.943] |
| Operating point | ResNet1D-SE band-limited | G→M | Overall | ≥300, goal 95% | Age–sex Specificity | 10,437 | 0.040 [0.034, 0.046] |
| Operating point | ResNet1D-SE band-limited | G→M | Overall | ≥300, goal 95% | Age–sex NPV | 10,437 | 0.309 [0.270, 0.347] |
| Operating point | ResNet1D-SE band-limited | G→M | Overall | ≥300, goal 95% | Age–sex PPV | 10,437 | 0.578 [0.568, 0.588] |
| Operating point | ResNet1D-SE band-limited | G→M | Overall | ≥300, goal 95% | Age–sex Fraction below threshold | 10,437 | 0.054 [0.049, 0.058] |
| Operating point | ResNet1D-SE band-limited | G→M | Overall | ≥300, goal 95% | Age–sex Prevalence | 10,437 | 0.584 [0.574, 0.593] |
| Operating point | ResNet1D-SE band-limited | M→G | Overall | ≥125, goal 90% | DL Sensitivity | 10,491 | 0.817 [0.807, 0.827] |
| Operating point | ResNet1D-SE band-limited | M→G | Overall | ≥125, goal 90% | DL Specificity | 10,491 | 0.643 [0.628, 0.659] |
| Operating point | ResNet1D-SE band-limited | M→G | Overall | ≥125, goal 90% | DL NPV | 10,491 | 0.693 [0.679, 0.708] |

| Analysis | Configuration | Direction | Cohort | Cut (pg/mL) or endpoint | Model or measure | Target n | Estimate [95% CI] |
|---|---|---|---|---|---|---|---|
| Operating point | ResNet1D-SE band-limited | M→G | Overall | ≥125, goal 90% | DL PPV | 10,491 | 0.780 [0.770, 0.791] |
| Operating point | ResNet1D-SE band-limited | M→G | Overall | ≥125, goal 90% | DL Fraction below threshold | 10,491 | 0.363 [0.354, 0.373] |
| Operating point | ResNet1D-SE band-limited | M→G | Overall | ≥125, goal 90% | DL Prevalence | 10,491 | 0.608 [0.599, 0.618] |
| Operating point | ResNet1D-SE band-limited | M→G | Overall | ≥125, goal 95% | DL Sensitivity | 10,491 | 0.898 [0.890, 0.905] |
| Operating point | ResNet1D-SE band-limited | M→G | Overall | ≥125, goal 95% | DL Specificity | 10,491 | 0.463 [0.447, 0.478] |
| Operating point | ResNet1D-SE band-limited | M→G | Overall | ≥125, goal 95% | DL NPV | 10,491 | 0.745 [0.728, 0.761] |
| Operating point | ResNet1D-SE band-limited | M→G | Overall | ≥125, goal 95% | DL PPV | 10,491 | 0.722 [0.712, 0.732] |
| Operating point | ResNet1D-SE band-limited | M→G | Overall | ≥125, goal 95% | DL Fraction below threshold | 10,491 | 0.244 [0.236, 0.252] |
| Operating point | ResNet1D-SE band-limited | M→G | Overall | ≥125, goal 95% | DL Prevalence | 10,491 | 0.608 [0.599, 0.618] |
| Operating point | ResNet1D-SE band-limited | M→G | Overall | ≥125, goal 90% | Standard ECG Sensitivity | 10,491 | 0.865 [0.856, 0.874] |
| Operating point | ResNet1D-SE band-limited | M→G | Overall | ≥125, goal 90% | Standard ECG Specificity | 10,491 | 0.267 [0.253, 0.280] |
| Operating point | ResNet1D-SE band-limited | M→G | Overall | ≥125, goal 90% | Standard ECG NPV | 10,491 | 0.560 [0.538, 0.581] |
| Operating point | ResNet1D-SE band-limited | M→G | Overall | ≥125, goal 90% | Standard ECG PPV | 10,491 | 0.647 [0.637, 0.657] |
| Operating point | ResNet1D-SE band-limited | M→G | Overall | ≥125, goal 90% | Standard ECG Fraction below threshold | 10,491 | 0.187 [0.179, 0.194] |
| Operating point | ResNet1D-SE band-limited | M→G | Overall | ≥125, goal 90% | Standard ECG Prevalence | 10,491 | 0.608 [0.599, 0.618] |
| Operating point | ResNet1D-SE band-limited | M→G | Overall | ≥125, goal 95% | Standard ECG Sensitivity | 10,491 | 0.936 [0.930, 0.942] |
| Operating point | ResNet1D-SE band-limited | M→G | Overall | ≥125, goal 95% | Standard ECG Specificity | 10,491 | 0.137 [0.127, 0.147] |
| Operating point | ResNet1D-SE band-limited | M→G | Overall | ≥125, goal 95% | Standard ECG NPV | 10,491 | 0.580 [0.547, 0.610] |
| Operating point | ResNet1D-SE band-limited | M→G | Overall | ≥125, goal 95% | Standard ECG PPV | 10,491 | 0.627 [0.618, 0.638] |
| Operating point | ResNet1D-SE band-limited | M→G | Overall | ≥125, goal 95% | Standard ECG Fraction below threshold | 10,491 | 0.093 [0.087, 0.098] |
| Operating point | ResNet1D-SE band-limited | M→G | Overall | ≥125, goal 95% | Standard ECG Prevalence | 10,491 | 0.608 [0.599, 0.618] |
| Operating point | ResNet1D-SE band-limited | M→G | Overall | ≥125, goal 90% | Age–sex Sensitivity | 10,491 | 0.937 [0.930, 0.943] |
| Operating point | ResNet1D-SE band-limited | M→G | Overall | ≥125, goal 90% | Age–sex Specificity | 10,491 | 0.108 [0.098, 0.117] |
| Operating point | ResNet1D-SE band-limited | M→G | Overall | ≥125, goal 90% | Age–sex NPV | 10,491 | 0.522 [0.488, 0.554] |
| Operating point | ResNet1D-SE band-limited | M→G | Overall | ≥125, goal 90% | Age–sex PPV | 10,491 | 0.620 [0.610, 0.630] |
| Operating point | ResNet1D-SE band-limited | M→G | Overall | ≥125, goal 90% | Age–sex Fraction below threshold | 10,491 | 0.081 [0.075, 0.086] |
| Operating point | ResNet1D-SE band-limited | M→G | Overall | ≥125, goal 90% | Age–sex Prevalence | 10,491 | 0.608 [0.599, 0.618] |
| Operating point | ResNet1D-SE band-limited | M→G | Overall | ≥125, goal 95% | Age–sex Sensitivity | 10,491 | 0.982 [0.978, 0.985] |
| Operating point | ResNet1D-SE band-limited | M→G | Overall | ≥125, goal 95% | Age–sex Specificity | 10,491 | 0.018 [0.014, 0.022] |
| Operating point | ResNet1D-SE band-limited | M→G | Overall | ≥125, goal 95% | Age–sex NPV | 10,491 | 0.389 [0.317, 0.457] |
| Operating point | ResNet1D-SE band-limited | M→G | Overall | ≥125, goal 95% | Age–sex PPV | 10,491 | 0.608 [0.599, 0.618] |
| Operating point | ResNet1D-SE band-limited | M→G | Overall | ≥125, goal 95% | Age–sex Fraction below threshold | 10,491 | 0.018 [0.016, 0.021] |
| Operating point | ResNet1D-SE band-limited | M→G | Overall | ≥125, goal 95% | Age–sex Prevalence | 10,491 | 0.608 [0.599, 0.618] |
| Operating point | ResNet1D-SE band-limited | M→G | Overall | ≥300, goal 90% | DL Sensitivity | 10,491 | 0.829 [0.818, 0.840] |
| Operating point | ResNet1D-SE band-limited | M→G | Overall | ≥300, goal 90% | DL Specificity | 10,491 | 0.736 [0.725, 0.748] |
| Operating point | ResNet1D-SE band-limited | M→G | Overall | ≥300, goal 90% | DL NPV | 10,491 | 0.859 [0.850, 0.869] |
| Operating point | ResNet1D-SE band-limited | M→G | Overall | ≥300, goal 90% | DL PPV | 10,491 | 0.689 [0.677, 0.702] |
| Operating point | ResNet1D-SE band-limited | M→G | Overall | ≥300, goal 90% | DL Fraction below threshold | 10,491 | 0.502 [0.493, 0.512] |
| Operating point | ResNet1D-SE band-limited | M→G | Overall | ≥300, goal 90% | DL Prevalence | 10,491 | 0.414 [0.404, 0.423] |
| Operating point | ResNet1D-SE band-limited | M→G | Overall | ≥300, goal 95% | DL Sensitivity | 10,491 | 0.898 [0.888, 0.906] |
| Operating point | ResNet1D-SE band-limited | M→G | Overall | ≥300, goal 95% | DL Specificity | 10,491 | 0.591 [0.579, 0.603] |
| Operating point | ResNet1D-SE band-limited | M→G | Overall | ≥300, goal 95% | DL NPV | 10,491 | 0.891 [0.881, 0.900] |
| Operating point | ResNet1D-SE band-limited | M→G | Overall | ≥300, goal 95% | DL PPV | 10,491 | 0.608 [0.596, 0.619] |
| Operating point | ResNet1D-SE band-limited | M→G | Overall | ≥300, goal 95% | DL Fraction below threshold | 10,491 | 0.389 [0.380, 0.398] |
| Operating point | ResNet1D-SE band-limited | M→G | Overall | ≥300, goal 95% | DL Prevalence | 10,491 | 0.414 [0.404, 0.423] |
| Operating point | ResNet1D-SE band-limited | M→G | Overall | ≥300, goal 90% | Standard ECG Sensitivity | 10,491 | 0.853 [0.843, 0.864] |
| Operating point | ResNet1D-SE band-limited | M→G | Overall | ≥300, goal 90% | Standard ECG Specificity | 10,491 | 0.365 [0.353, 0.377] |
| Operating point | ResNet1D-SE band-limited | M→G | Overall | ≥300, goal 90% | Standard ECG NPV | 10,491 | 0.779 [0.764, 0.794] |
| Operating point | ResNet1D-SE band-limited | M→G | Overall | ≥300, goal 90% | Standard ECG PPV | 10,491 | 0.487 [0.475, 0.498] |
| Operating point | ResNet1D-SE band-limited | M→G | Overall | ≥300, goal 90% | Standard ECG Fraction below threshold | 10,491 | 0.275 [0.266, 0.283] |
| Operating point | ResNet1D-SE band-limited | M→G | Overall | ≥300, goal 90% | Standard ECG Prevalence | 10,491 | 0.414 [0.404, 0.423] |
| Operating point | ResNet1D-SE band-limited | M→G | Overall | ≥300, goal 95% | Standard ECG Sensitivity | 10,491 | 0.944 [0.936, 0.950] |
| Operating point | ResNet1D-SE band-limited | M→G | Overall | ≥300, goal 95% | Standard ECG Specificity | 10,491 | 0.168 [0.159, 0.178] |

| Analysis | Configuration | Direction | Cohort | Cut (pg/mL) or endpoint | Model or measure | Target n | Estimate [95% CI] |
| --- | --- | --- | --- | --- | --- | --- | --- |
| Operating point | ResNet1D-SE band-limited | M→G | Overall | ≥300, goal 95% | Standard ECG NPV | 10,491 | 0.808 [0.786, 0.830] |
| Operating point | ResNet1D-SE band-limited | M→G | Overall | ≥300, goal 95% | Standard ECG PPV | 10,491 | 0.444 [0.435, 0.454] |
| Operating point | ResNet1D-SE band-limited | M→G | Overall | ≥300, goal 95% | Standard ECG Fraction below threshold | 10,491 | 0.122 [0.116, 0.128] |
| Operating point | ResNet1D-SE band-limited | M→G | Overall | ≥300, goal 95% | Standard ECG Prevalence | 10,491 | 0.414 [0.404, 0.423] |
| Operating point | ResNet1D-SE band-limited | M→G | Overall | ≥300, goal 90% | Age–sex Sensitivity | 10,491 | 0.932 [0.924, 0.939] |
| Operating point | ResNet1D-SE band-limited | M→G | Overall | ≥300, goal 90% | Age–sex Specificity | 10,491 | 0.089 [0.082, 0.096] |
| Operating point | ResNet1D-SE band-limited | M→G | Overall | ≥300, goal 90% | Age–sex NPV | 10,491 | 0.649 [0.616, 0.680] |
| Operating point | ResNet1D-SE band-limited | M→G | Overall | ≥300, goal 90% | Age–sex PPV | 10,491 | 0.419 [0.409, 0.429] |
| Operating point | ResNet1D-SE band-limited | M→G | Overall | ≥300, goal 90% | Age–sex Fraction below threshold | 10,491 | 0.081 [0.076, 0.086] |
| Operating point | ResNet1D-SE band-limited | M→G | Overall | ≥300, goal 90% | Age–sex Prevalence | 10,491 | 0.414 [0.404, 0.423] |
| Operating point | ResNet1D-SE band-limited | M→G | Overall | ≥300, goal 95% | Age–sex Sensitivity | 10,491 | 0.980 [0.976, 0.984] |
| Operating point | ResNet1D-SE band-limited | M→G | Overall | ≥300, goal 95% | Age–sex Specificity | 10,491 | 0.010 [0.007, 0.012] |
| Operating point | ResNet1D-SE band-limited | M→G | Overall | ≥300, goal 95% | Age–sex NPV | 10,491 | 0.414 [0.336, 0.496] |
| Operating point | ResNet1D-SE band-limited | M→G | Overall | ≥300, goal 95% | Age–sex PPV | 10,491 | 0.411 [0.402, 0.421] |
| Operating point | ResNet1D-SE band-limited | M→G | Overall | ≥300, goal 95% | Age–sex Fraction below threshold | 10,491 | 0.014 [0.012, 0.016] |
| Operating point | ResNet1D-SE band-limited | M→G | Overall | ≥300, goal 95% | Age–sex Prevalence | 10,491 | 0.414 [0.404, 0.423] |
| Calibration | ResNet1D-SE band-limited | G→M | Overall | log NT-proBNP | DL: Calibration-in-the-large | 9,784 | −0.092 [−0.103, −0.080] |
| Calibration | ResNet1D-SE band-limited | G→M | Overall | log NT-proBNP | DL: OLS slope | 9,784 | 0.951 [0.933, 0.970] |
| Calibration | ResNet1D-SE band-limited | G→M | Overall | SPAP | DL: Calibration-in-the-large | 10,437 | −1.005 [−1.230, −0.785] |
| Calibration | ResNet1D-SE band-limited | G→M | Overall | SPAP | DL: OLS slope | 10,437 | 1.092 [1.047, 1.141] |
| Calibration | ResNet1D-SE band-limited | G→M | Overall | NYHA III–IV | DL: Calibration intercept (slope fixed to 1) | 10,437 | 0.285 [0.240, 0.328] |
| Calibration | ResNet1D-SE band-limited | G→M | Overall | NYHA III–IV | DL: Calibration slope | 10,437 | 0.777 [0.736, 0.820] |
| Calibration | ResNet1D-SE band-limited | G→M | Overall | NYHA III–IV | DL: Joint-fit intercept | 10,437 | 0.232 [0.190, 0.273] |
| Calibration | ResNet1D-SE band-limited | G→M | Overall | NYHA III–IV | DL: Brier score | 10,437 | 0.218 [0.214, 0.222] |
| Calibration | ResNet1D-SE band-limited | G→M | Overall | NYHA III–IV | DL with source Platt: Calibration intercept (slope fixed to 1) | 10,437 | 0.296 [0.252, 0.339] |
| Calibration | ResNet1D-SE band-limited | G→M | Overall | NYHA III–IV | DL with source Platt: Calibration slope | 10,437 | 0.795 [0.752, 0.839] |
| Calibration | ResNet1D-SE band-limited | G→M | Overall | NYHA III–IV | DL with source Platt: Joint-fit intercept | 10,437 | 0.245 [0.204, 0.287] |
| Calibration | ResNet1D-SE band-limited | G→M | Overall | NYHA III–IV | DL with source Platt: Brier score | 10,437 | 0.218 [0.214, 0.222] |
| Calibration | ResNet1D-SE band-limited | G→M | Preserved EF | log NT-proBNP | DL: Calibration-in-the-large | 7,330 | −0.084 [−0.097, −0.070] |
| Calibration | ResNet1D-SE band-limited | G→M | Preserved EF | log NT-proBNP | DL: OLS slope | 7,330 | 1.027 [0.998, 1.056] |
| Calibration | ResNet1D-SE band-limited | G→M | Preserved EF | SPAP | DL: Calibration-in-the-large | 7,881 | −0.736 [−0.983, −0.487] |
| Calibration | ResNet1D-SE band-limited | G→M | Preserved EF | SPAP | DL: OLS slope | 7,881 | 1.117 [1.053, 1.182] |
| Calibration | ResNet1D-SE band-limited | G→M | Preserved EF | NYHA III–IV | DL: Calibration intercept (slope fixed to 1) | 7,881 | 0.465 [0.414, 0.511] |
| Calibration | ResNet1D-SE band-limited | G→M | Preserved EF | NYHA III–IV | DL: Calibration slope | 7,881 | 0.870 [0.805, 0.941] |
| Calibration | ResNet1D-SE band-limited | G→M | Preserved EF | NYHA III–IV | DL: Joint-fit intercept | 7,881 | 0.381 [0.316, 0.444] |
| Calibration | ResNet1D-SE band-limited | G→M | Preserved EF | NYHA III–IV | DL: Brier score | 7,881 | 0.234 [0.230, 0.239] |
| Calibration | ResNet1D-SE band-limited | G→M | Preserved EF | NYHA III–IV | DL with source Platt: Calibration intercept (slope fixed to 1) | 7,881 | 0.374 [0.322, 0.420] |
| Calibration | ResNet1D-SE band-limited | G→M | Preserved EF | NYHA III–IV | DL with source Platt: Calibration slope | 7,881 | 0.840 [0.777, 0.909] |
| Calibration | ResNet1D-SE band-limited | G→M | Preserved EF | NYHA III–IV | DL with source Platt: Joint-fit intercept | 7,881 | 0.284 [0.223, 0.343] |
| Calibration | ResNet1D-SE band-limited | G→M | Preserved EF | NYHA III–IV | DL with source Platt: Brier score | 7,881 | 0.231 [0.227, 0.235] |
| Calibration | ResNet1D-SE band-limited | M→G | Overall | log NT-proBNP | DL: Calibration-in-the-large | 9,566 | 0.058 [0.047, 0.069] |
| Calibration | ResNet1D-SE band-limited | M→G | Overall | log NT-proBNP | DL: OLS slope | 9,566 | 1.072 [1.050, 1.092] |
| Calibration | ResNet1D-SE band-limited | M→G | Overall | SPAP | DL: Calibration-in-the-large | 10,491 | 0.094 [−0.074, 0.261] |
| Calibration | ResNet1D-SE band-limited | M→G | Overall | SPAP | DL: OLS slope | 10,491 | 0.992 [0.936, 1.049] |
| Calibration | ResNet1D-SE band-limited | M→G | Overall | NYHA III–IV | DL: Calibration intercept (slope fixed to 1) | 10,491 | −0.283 [−0.325, −0.241] |
| Calibration | ResNet1D-SE band-limited | M→G | Overall | NYHA III–IV | DL: Calibration slope | 10,491 | 1.281 [1.219, 1.342] |
| Calibration | ResNet1D-SE band-limited | M→G | Overall | NYHA III–IV | DL: Joint-fit intercept | 10,491 | −0.225 [−0.273, −0.179] |
| Calibration | ResNet1D-SE band-limited | M→G | Overall | NYHA III–IV | DL: Brier score | 10,491 | 0.196 [0.193, 0.199] |
| Calibration | ResNet1D-SE band-limited | M→G | Overall | NYHA III–IV | DL with source Platt: Calibration intercept (slope fixed to 1) | 10,491 | −0.334 [−0.376, −0.292] |
| Calibration | ResNet1D-SE band-limited | M→G | Overall | NYHA III–IV | DL with source Platt: Calibration slope | 10,491 | 1.286 [1.224, 1.347] |

| Analysis | Configuration | Direction | Cohort | Cut (pg/mL) or endpoint | Model or measure | Target n | Estimate [95% CI] |
|---|---|---|---|---|---|---|---|
| Calibration | ResNet1D-SE band-limited | M→G | Overall | NYHA III–IV | DL with source Platt: Joint-fit intercept | 10,491 | −0.290 [−0.336, −0.244] |
| Calibration | ResNet1D-SE band-limited | M→G | Overall | NYHA III–IV | DL with source Platt: Brier score | 10,491 | 0.197 [0.195, 0.200] |
| Calibration | ResNet1D-SE band-limited | M→G | Preserved EF | log NT-proBNP | DL: Calibration-in-the-large | 7,790 | 0.066 [0.054, 0.078] |
| Calibration | ResNet1D-SE band-limited | M→G | Preserved EF | log NT-proBNP | DL: OLS slope | 7,790 | 1.061 [1.031, 1.091] |
| Calibration | ResNet1D-SE band-limited | M→G | Preserved EF | SPAP | DL: Calibration-in-the-large | 8,691 | −0.198 [−0.366, −0.038] |
| Calibration | ResNet1D-SE band-limited | M→G | Preserved EF | SPAP | DL: OLS slope | 8,691 | 0.958 [0.883, 1.042] |
| Calibration | ResNet1D-SE band-limited | M→G | Preserved EF | NYHA III–IV | DL: Calibration intercept (slope fixed to 1) | 8,691 | −0.332 [−0.379, −0.286] |
| Calibration | ResNet1D-SE band-limited | M→G | Preserved EF | NYHA III–IV | DL: Calibration slope | 8,691 | 1.311 [1.225, 1.403] |
| Calibration | ResNet1D-SE band-limited | M→G | Preserved EF | NYHA III–IV | DL: Joint-fit intercept | 8,691 | −0.199 [−0.261, −0.139] |
| Calibration | ResNet1D-SE band-limited | M→G | Preserved EF | NYHA III–IV | DL: Brier score | 8,691 | 0.196 [0.193, 0.199] |
| Calibration | ResNet1D-SE band-limited | M→G | Preserved EF | NYHA III–IV | DL with source Platt: Calibration intercept (slope fixed to 1) | 8,691 | −0.411 [−0.458, −0.365] |
| Calibration | ResNet1D-SE band-limited | M→G | Preserved EF | NYHA III–IV | DL with source Platt: Calibration slope | 8,691 | 1.261 [1.178, 1.349] |
| Calibration | ResNet1D-SE band-limited | M→G | Preserved EF | NYHA III–IV | DL with source Platt: Joint-fit intercept | 8,691 | −0.320 [−0.378, −0.264] |
| Calibration | ResNet1D-SE band-limited | M→G | Preserved EF | NYHA III–IV | DL with source Platt: Brier score | 8,691 | 0.198 [0.195, 0.201] |
| Decision curves | ResNet1D-SE band-limited | G→M | Overall | ≥125 at p=0.05 | DL − Standard / DL − treat everyone | 10,437 | +0.0000 [+0.0000, +0.0000] / +0.0000 [+0.0000, +0.0000] |
| Decision curves | ResNet1D-SE band-limited | G→M | Overall | ≥125 at p=0.06 | DL − Standard / DL − treat everyone | 10,437 | +0.0000 [+0.0000, +0.0000] / +0.0000 [+0.0000, +0.0000] |
| Decision curves | ResNet1D-SE band-limited | G→M | Overall | ≥125 at p=0.07 | DL − Standard / DL − treat everyone | 10,437 | +0.0000 [+0.0000, +0.0000] / +0.0000 [+0.0000, +0.0000] |
| Decision curves | ResNet1D-SE band-limited | G→M | Overall | ≥125 at p=0.08 | DL − Standard / DL − treat everyone | 10,437 | −0.0001 [−0.0003, +0.0001] / −0.0001 [−0.0003, +0.0001] |
| Decision curves | ResNet1D-SE band-limited | G→M | Overall | ≥125 at p=0.09 | DL − Standard / DL − treat everyone | 10,437 | −0.0001 [−0.0004, +0.0001] / −0.0001 [−0.0004, +0.0001] |
| Decision curves | ResNet1D-SE band-limited | G→M | Overall | ≥125 at p=0.10 | DL − Standard / DL − treat everyone | 10,437 | −0.0001 [−0.0005, +0.0002] / −0.0001 [−0.0005, +0.0002] |
| Decision curves | ResNet1D-SE band-limited | G→M | Overall | ≥125 at p=0.11 | DL − Standard / DL − treat everyone | 10,437 | −0.0001 [−0.0006, +0.0003] / −0.0001 [−0.0006, +0.0003] |
| Decision curves | ResNet1D-SE band-limited | G→M | Overall | ≥125 at p=0.12 | DL − Standard / DL − treat everyone | 10,437 | +0.0000 [−0.0005, +0.0004] / +0.0000 [−0.0005, +0.0004] |
| Decision curves | ResNet1D-SE band-limited | G→M | Overall | ≥125 at p=0.13 | DL − Standard / DL − treat everyone | 10,437 | +0.0002 [−0.0003, +0.0007] / +0.0002 [−0.0003, +0.0007] |
| Decision curves | ResNet1D-SE band-limited | G→M | Overall | ≥125 at p=0.14 | DL − Standard / DL − treat everyone | 10,437 | +0.0001 [−0.0007, +0.0008] / +0.0001 [−0.0006, +0.0008] |
| Decision curves | ResNet1D-SE band-limited | G→M | Overall | ≥125 at p=0.15 | DL − Standard / DL − treat everyone | 10,437 | +0.0003 [−0.0006, +0.0010] / +0.0003 [−0.0005, +0.0011] |
| Decision curves | ResNet1D-SE band-limited | G→M | Overall | ≥125 at p=0.16 | DL − Standard / DL − treat everyone | 10,437 | +0.0005 [−0.0006, +0.0015] / +0.0004 [−0.0007, +0.0013] |
| Decision curves | ResNet1D-SE band-limited | G→M | Overall | ≥125 at p=0.17 | DL − Standard / DL − treat everyone | 10,437 | +0.0010 [−0.0002, +0.0021] / +0.0008 [−0.0003, +0.0018] |
| Decision curves | ResNet1D-SE band-limited | G→M | Overall | ≥125 at p=0.18 | DL − Standard / DL − treat everyone | 10,437 | +0.0013 [−0.0001, +0.0024] / +0.0011 [−0.0001, +0.0022] |
| Decision curves | ResNet1D-SE band-limited | G→M | Overall | ≥125 at p=0.19 | DL − Standard / DL − treat everyone | 10,437 | +0.0020 [+0.0006, +0.0032] / +0.0019 [+0.0006, +0.0031] |
| Decision curves | ResNet1D-SE band-limited | G→M | Overall | ≥125 at p=0.20 | DL − Standard / DL − treat everyone | 10,437 | +0.0025 [+0.0010, +0.0040] / +0.0023 [+0.0008, +0.0036] |
| Decision curves | ResNet1D-SE band-limited | G→M | Overall | ≥125 at p=0.21 | DL − Standard / DL − treat everyone | 10,437 | +0.0032 [+0.0015, +0.0050] / +0.0027 [+0.0010, +0.0043] |
| Decision curves | ResNet1D-SE band-limited | G→M | Overall | ≥125 at p=0.22 | DL − Standard / DL − treat everyone | 10,437 | +0.0044 [+0.0024, +0.0063] / +0.0034 [+0.0015, +0.0052] |
| Decision curves | ResNet1D-SE band-limited | G→M | Overall | ≥125 at p=0.23 | DL − Standard / DL − treat everyone | 10,437 | +0.0059 [+0.0039, +0.0082] / +0.0040 [+0.0021, +0.0060] |
| Decision curves | ResNet1D-SE band-limited | G→M | Overall | ≥125 at p=0.24 | DL − Standard / DL − treat everyone | 10,437 | +0.0071 [+0.0048, +0.0096] / +0.0048 [+0.0027, +0.0070] |
| Decision curves | ResNet1D-SE band-limited | G→M | Overall | ≥125 at p=0.25 | DL − Standard / DL − treat everyone | 10,437 | +0.0086 [+0.0059, +0.0113] / +0.0054 [+0.0031, +0.0078] |
| Decision curves | ResNet1D-SE band-limited | G→M | Overall | ≥125 at p=0.26 | DL − Standard / DL − treat everyone | 10,437 | +0.0097 [+0.0068, +0.0127] / +0.0062 [+0.0036, +0.0088] |
| Decision curves | ResNet1D-SE band-limited | G→M | Overall | ≥125 at p=0.27 | DL − Standard / DL − treat everyone | 10,437 | +0.0111 [+0.0079, +0.0143] / +0.0067 [+0.0039, +0.0096] |
| Decision curves | ResNet1D-SE band-limited | G→M | Overall | ≥125 at p=0.28 | DL − Standard / DL − treat everyone | 10,437 | +0.0133 [+0.0099, +0.0169] / +0.0083 [+0.0054, +0.0114] |
| Decision curves | ResNet1D-SE band-limited | G→M | Overall | ≥125 at p=0.29 | DL − Standard / DL − treat everyone | 10,437 | +0.0159 [+0.0124, +0.0196] / +0.0103 [+0.0071, +0.0135] |
| Decision curves | ResNet1D-SE band-limited | G→M | Overall | ≥125 at p=0.30 | DL − Standard / DL − treat everyone | 10,437 | +0.0176 [+0.0136, +0.0217] / +0.0109 [+0.0073, +0.0144] |
| Decision curves | ResNet1D-SE band-limited | G→M | Overall | ≥125 at p=0.31 | DL − Standard / DL − treat everyone | 10,437 | +0.0197 [+0.0155, +0.0240] / +0.0117 [+0.0080, +0.0155] |
| Decision curves | ResNet1D-SE band-limited | G→M | Overall | ≥125 at p=0.32 | DL − Standard / DL − treat everyone | 10,437 | +0.0209 [+0.0165, +0.0254] / +0.0125 [+0.0085, +0.0166] |
| Decision curves | ResNet1D-SE band-limited | G→M | Overall | ≥125 at p=0.33 | DL − Standard / DL − treat everyone | 10,437 | +0.0223 [+0.0177, +0.0271] / +0.0136 [+0.0092, +0.0179] |
| Decision curves | ResNet1D-SE band-limited | G→M | Overall | ≥125 at p=0.34 | DL − Standard / DL − treat everyone | 10,437 | +0.0264 [+0.0214, +0.0317] / +0.0155 [+0.0111, +0.0202] |
| Decision curves | ResNet1D-SE band-limited | G→M | Overall | ≥125 at p=0.35 | DL − Standard / DL − treat everyone | 10,437 | +0.0278 [+0.0225, +0.0331] / +0.0170 [+0.0122, +0.0219] |
| Decision curves | ResNet1D-SE band-limited | G→M | Overall | ≥125 at p=0.36 | DL − Standard / DL − treat everyone | 10,437 | +0.0308 [+0.0254, +0.0366] / +0.0189 [+0.0141, +0.0240] |
| Decision curves | ResNet1D-SE band-limited | G→M | Overall | ≥125 at p=0.37 | DL − Standard / DL − treat everyone | 10,437 | +0.0352 [+0.0296, +0.0412] / +0.0212 [+0.0161, +0.0266] |
| Decision curves | ResNet1D-SE band-limited | G→M | Overall | ≥125 at p=0.38 | DL − Standard / DL − treat everyone | 10,437 | +0.0382 [+0.0323, +0.0443] / +0.0236 [+0.0177, +0.0292] |
| Decision curves | ResNet1D-SE band-limited | G→M | Overall | ≥125 at p=0.39 | DL − Standard / DL − treat everyone | 10,437 | +0.0422 [+0.0358, +0.0487] / +0.0261 [+0.0202, +0.0319] |
| Decision curves | ResNet1D-SE band-limited | G→M | Overall | ≥125 at p=0.40 | DL − Standard / DL − treat everyone | 10,437 | +0.0442 [+0.0378, +0.0509] / +0.0296 [+0.0233, +0.0355] |
| Decision curves | ResNet1D-SE band-limited | G→M | Overall | ≥125 at p=0.41 | DL − Standard / DL − treat everyone | 10,437 | +0.0446 [+0.0377, +0.0514] / +0.0304 [+0.0237, +0.0367] |
| Decision curves | ResNet1D-SE band-limited | G→M | Overall | ≥125 at p=0.42 | DL − Standard / DL − treat everyone | 10,437 | +0.0488 [+0.0416, +0.0561] / +0.0334 [+0.0267, +0.0400] |

| Analysis | Configuration | Direction | Cohort | Cut (pg/mL) or endpoint | Model or measure | Target n | Estimate [95% CI] |
|---|---|---|---|---|---|---|---|
| Decision curves | ResNet1D-SE band-limited | G→M | Overall | ≥125 at p=0.43 | DL − Standard / DL − treat everyone | 10,437 | +0.0520 [+0.0446, +0.0596] / +0.0367 [+0.0297, +0.0437] |
| Decision curves | ResNet1D-SE band-limited | G→M | Overall | ≥125 at p=0.44 | DL − Standard / DL − treat everyone | 10,437 | +0.0539 [+0.0465, +0.0618] / +0.0402 [+0.0326, +0.0474] |
| Decision curves | ResNet1D-SE band-limited | G→M | Overall | ≥125 at p=0.45 | DL − Standard / DL − treat everyone | 10,437 | +0.0580 [+0.0503, +0.0662] / +0.0447 [+0.0370, +0.0525] |
| Decision curves | ResNet1D-SE band-limited | G→M | Overall | ≥125 at p=0.46 | DL − Standard / DL − treat everyone | 10,437 | +0.0598 [+0.0519, +0.0684] / +0.0481 [+0.0400, +0.0560] |
| Decision curves | ResNet1D-SE band-limited | G→M | Overall | ≥125 at p=0.47 | DL − Standard / DL − treat everyone | 10,437 | +0.0633 [+0.0549, +0.0719] / +0.0530 [+0.0444, +0.0613] |
| Decision curves | ResNet1D-SE band-limited | G→M | Overall | ≥125 at p=0.48 | DL − Standard / DL − treat everyone | 10,437 | +0.0648 [+0.0561, +0.0737] / +0.0562 [+0.0473, +0.0648] |
| Decision curves | ResNet1D-SE band-limited | G→M | Overall | ≥125 at p=0.49 | DL − Standard / DL − treat everyone | 10,437 | +0.0696 [+0.0608, +0.0786] / +0.0620 [+0.0528, +0.0713] |
| Decision curves | ResNet1D-SE band-limited | G→M | Overall | ≥125 at p=0.50 | DL − Standard / DL − treat everyone | 10,437 | +0.0730 [+0.0641, +0.0823] / +0.0676 [+0.0579, +0.0773] |
| Decision curves | ResNet1D-SE band-limited | G→M | Overall | ≥125 at p=0.51 | DL − Standard / DL − treat everyone | 10,437 | +0.0768 [+0.0674, +0.0862] / +0.0723 [+0.0623, +0.0820] |
| Decision curves | ResNet1D-SE band-limited | G→M | Overall | ≥125 at p=0.52 | DL − Standard / DL − treat everyone | 10,437 | +0.0809 [+0.0713, +0.0906] / +0.0789 [+0.0685, +0.0895] |
| Decision curves | ResNet1D-SE band-limited | G→M | Overall | ≥125 at p=0.53 | DL − Standard / DL − treat everyone | 10,437 | +0.0835 [+0.0739, +0.0937] / +0.0847 [+0.0739, +0.0956] |
| Decision curves | ResNet1D-SE band-limited | G→M | Overall | ≥125 at p=0.54 | DL − Standard / DL − treat everyone | 10,437 | +0.0875 [+0.0776, +0.0979] / +0.0915 [+0.0801, +0.1028] |
| Decision curves | ResNet1D-SE band-limited | G→M | Overall | ≥125 at p=0.55 | DL − Standard / DL − treat everyone | 10,437 | +0.0925 [+0.0825, +0.1029] / +0.0986 [+0.0867, +0.1105] |
| Decision curves | ResNet1D-SE band-limited | G→M | Overall | ≥125 at p=0.56 | DL − Standard / DL − treat everyone | 10,437 | +0.0949 [+0.0848, +0.1055] / +0.1052 [+0.0927, +0.1177] |
| Decision curves | ResNet1D-SE band-limited | G→M | Overall | ≥125 at p=0.57 | DL − Standard / DL − treat everyone | 10,437 | +0.1011 [+0.0903, +0.1118] / +0.1139 [+0.1011, +0.1269] |
| Decision curves | ResNet1D-SE band-limited | G→M | Overall | ≥125 at p=0.58 | DL − Standard / DL − treat everyone | 10,437 | +0.1047 [+0.0940, +0.1157] / +0.1239 [+0.1109, +0.1372] |
| Decision curves | ResNet1D-SE band-limited | G→M | Overall | ≥125 at p=0.59 | DL − Standard / DL − treat everyone | 10,437 | +0.1059 [+0.0951, +0.1167] / +0.1338 [+0.1205, +0.1476] |
| Decision curves | ResNet1D-SE band-limited | G→M | Overall | ≥125 at p=0.60 | DL − Standard / DL − treat everyone | 10,437 | +0.1076 [+0.0961, +0.1188] / +0.1430 [+0.1292, +0.1575] |
| Decision curves | ResNet1D-SE band-limited | M→G | Overall | ≥125 at p=0.05 | DL − Standard / DL − treat everyone | 10,491 | +0.0000 [+0.0000, +0.0000] / +0.0000 [+0.0000, +0.0000] |
| Decision curves | ResNet1D-SE band-limited | M→G | Overall | ≥125 at p=0.06 | DL − Standard / DL − treat everyone | 10,491 | +0.0000 [+0.0000, +0.0000] / +0.0000 [+0.0000, +0.0000] |
| Decision curves | ResNet1D-SE band-limited | M→G | Overall | ≥125 at p=0.07 | DL − Standard / DL − treat everyone | 10,491 | +0.0000 [+0.0000, +0.0000] / +0.0000 [+0.0000, +0.0000] |
| Decision curves | ResNet1D-SE band-limited | M→G | Overall | ≥125 at p=0.08 | DL − Standard / DL − treat everyone | 10,491 | +0.0000 [+0.0000, +0.0001] / +0.0000 [+0.0000, +0.0001] |
| Decision curves | ResNet1D-SE band-limited | M→G | Overall | ≥125 at p=0.09 | DL − Standard / DL − treat everyone | 10,491 | +0.0000 [−0.0002, +0.0002] / +0.0000 [−0.0002, +0.0002] |
| Decision curves | ResNet1D-SE band-limited | M→G | Overall | ≥125 at p=0.10 | DL − Standard / DL − treat everyone | 10,491 | +0.0002 [−0.0001, +0.0004] / +0.0002 [−0.0001, +0.0004] |
| Decision curves | ResNet1D-SE band-limited | M→G | Overall | ≥125 at p=0.11 | DL − Standard / DL − treat everyone | 10,491 | +0.0002 [−0.0002, +0.0006] / +0.0002 [−0.0002, +0.0006] |
| Decision curves | ResNet1D-SE band-limited | M→G | Overall | ≥125 at p=0.12 | DL − Standard / DL − treat everyone | 10,491 | +0.0001 [−0.0005, +0.0006] / +0.0001 [−0.0005, +0.0006] |
| Decision curves | ResNet1D-SE band-limited | M→G | Overall | ≥125 at p=0.13 | DL − Standard / DL − treat everyone | 10,491 | +0.0005 [−0.0002, +0.0011] / +0.0005 [−0.0002, +0.0011] |
| Decision curves | ResNet1D-SE band-limited | M→G | Overall | ≥125 at p=0.14 | DL − Standard / DL − treat everyone | 10,491 | +0.0003 [−0.0007, +0.0011] / +0.0003 [−0.0006, +0.0011] |
| Decision curves | ResNet1D-SE band-limited | M→G | Overall | ≥125 at p=0.15 | DL − Standard / DL − treat everyone | 10,491 | +0.0009 [−0.0002, +0.0018] / +0.0008 [−0.0003, +0.0018] |
| Decision curves | ResNet1D-SE band-limited | M→G | Overall | ≥125 at p=0.16 | DL − Standard / DL − treat everyone | 10,491 | +0.0006 [−0.0006, +0.0018] / +0.0006 [−0.0007, +0.0018] |
| Decision curves | ResNet1D-SE band-limited | M→G | Overall | ≥125 at p=0.17 | DL − Standard / DL − treat everyone | 10,491 | +0.0015 [+0.0000, +0.0028] / +0.0015 [+0.0001, +0.0027] |
| Decision curves | ResNet1D-SE band-limited | M→G | Overall | ≥125 at p=0.18 | DL − Standard / DL − treat everyone | 10,491 | +0.0015 [−0.0001, +0.0030] / +0.0016 [−0.0001, +0.0031] |
| Decision curves | ResNet1D-SE band-limited | M→G | Overall | ≥125 at p=0.19 | DL − Standard / DL − treat everyone | 10,491 | +0.0023 [+0.0005, +0.0040] / +0.0023 [+0.0006, +0.0040] |
| Decision curves | ResNet1D-SE band-limited | M→G | Overall | ≥125 at p=0.20 | DL − Standard / DL − treat everyone | 10,491 | +0.0039 [+0.0019, +0.0058] / +0.0039 [+0.0019, +0.0058] |
| Decision curves | ResNet1D-SE band-limited | M→G | Overall | ≥125 at p=0.21 | DL − Standard / DL − treat everyone | 10,491 | +0.0050 [+0.0028, +0.0071] / +0.0050 [+0.0029, +0.0071] |
| Decision curves | ResNet1D-SE band-limited | M→G | Overall | ≥125 at p=0.22 | DL − Standard / DL − treat everyone | 10,491 | +0.0065 [+0.0040, +0.0087] / +0.0065 [+0.0041, +0.0086] |
| Decision curves | ResNet1D-SE band-limited | M→G | Overall | ≥125 at p=0.23 | DL − Standard / DL − treat everyone | 10,491 | +0.0075 [+0.0049, +0.0100] / +0.0075 [+0.0048, +0.0099] |
| Decision curves | ResNet1D-SE band-limited | M→G | Overall | ≥125 at p=0.24 | DL − Standard / DL − treat everyone | 10,491 | +0.0088 [+0.0060, +0.0116] / +0.0088 [+0.0060, +0.0115] |
| Decision curves | ResNet1D-SE band-limited | M→G | Overall | ≥125 at p=0.25 | DL − Standard / DL − treat everyone | 10,491 | +0.0099 [+0.0068, +0.0130] / +0.0098 [+0.0066, +0.0128] |
| Decision curves | ResNet1D-SE band-limited | M→G | Overall | ≥125 at p=0.26 | DL − Standard / DL − treat everyone | 10,491 | +0.0120 [+0.0086, +0.0153] / +0.0117 [+0.0084, +0.0150] |
| Decision curves | ResNet1D-SE band-limited | M→G | Overall | ≥125 at p=0.27 | DL − Standard / DL − treat everyone | 10,491 | +0.0148 [+0.0111, +0.0183] / +0.0145 [+0.0109, +0.0180] |
| Decision curves | ResNet1D-SE band-limited | M→G | Overall | ≥125 at p=0.28 | DL − Standard / DL − treat everyone | 10,491 | +0.0184 [+0.0147, +0.0223] / +0.0180 [+0.0143, +0.0218] |
| Decision curves | ResNet1D-SE band-limited | M→G | Overall | ≥125 at p=0.29 | DL − Standard / DL − treat everyone | 10,491 | +0.0204 [+0.0163, +0.0243] / +0.0199 [+0.0158, +0.0237] |
| Decision curves | ResNet1D-SE band-limited | M→G | Overall | ≥125 at p=0.30 | DL − Standard / DL − treat everyone | 10,491 | +0.0223 [+0.0179, +0.0265] / +0.0217 [+0.0174, +0.0260] |
| Decision curves | ResNet1D-SE band-limited | M→G | Overall | ≥125 at p=0.31 | DL − Standard / DL − treat everyone | 10,491 | +0.0254 [+0.0207, +0.0300] / +0.0248 [+0.0203, +0.0294] |
| Decision curves | ResNet1D-SE band-limited | M→G | Overall | ≥125 at p=0.32 | DL − Standard / DL − treat everyone | 10,491 | +0.0292 [+0.0244, +0.0337] / +0.0287 [+0.0241, +0.0335] |
| Decision curves | ResNet1D-SE band-limited | M→G | Overall | ≥125 at p=0.33 | DL − Standard / DL − treat everyone | 10,491 | +0.0312 [+0.0259, +0.0361] / +0.0308 [+0.0258, +0.0357] |
| Decision curves | ResNet1D-SE band-limited | M→G | Overall | ≥125 at p=0.34 | DL − Standard / DL − treat everyone | 10,491 | +0.0349 [+0.0294, +0.0402] / +0.0343 [+0.0289, +0.0395] |
| Decision curves | ResNet1D-SE band-limited | M→G | Overall | ≥125 at p=0.35 | DL − Standard / DL − treat everyone | 10,491 | +0.0373 [+0.0314, +0.0429] / +0.0372 [+0.0315, +0.0427] |
| Decision curves | ResNet1D-SE band-limited | M→G | Overall | ≥125 at p=0.36 | DL − Standard / DL − treat everyone | 10,491 | +0.0410 [+0.0349, +0.0470] / +0.0413 [+0.0353, +0.0471] |
| Decision curves | ResNet1D-SE band-limited | M→G | Overall | ≥125 at p=0.37 | DL − Standard / DL − treat everyone | 10,491 | +0.0449 [+0.0383, +0.0511] / +0.0453 [+0.0388, +0.0515] |
| Decision curves | ResNet1D-SE band-limited | M→G | Overall | ≥125 at p=0.38 | DL − Standard / DL − treat everyone | 10,491 | +0.0485 [+0.0415, +0.0548] / +0.0488 [+0.0420, +0.0552] |
| Decision curves | ResNet1D-SE band-limited | M→G | Overall | ≥125 at p=0.39 | DL − Standard / DL − treat everyone | 10,491 | +0.0516 [+0.0444, +0.0584] / +0.0532 [+0.0460, +0.0600] |

| Analysis | Configuration | Direction | Cohort | Cut (pg/mL) or endpoint | Model or measure | Target n | Estimate [95% CI] |
| --- | --- | --- | --- | --- | --- | --- | --- |
| Decision curves | ResNet1D-SE band-limited | M→G | Overall | ≥125 at p=0.40 | DL − Standard / DL − treat everyone | 10,491 | +0.0571 [+0.0498, +0.0642] / +0.0591 [+0.0519, +0.0662] |
| Decision curves | ResNet1D-SE band-limited | M→G | Overall | ≥125 at p=0.41 | DL − Standard / DL − treat everyone | 10,491 | +0.0629 [+0.0553, +0.0704] / +0.0649 [+0.0573, +0.0724] |
| Decision curves | ResNet1D-SE band-limited | M→G | Overall | ≥125 at p=0.42 | DL − Standard / DL − treat everyone | 10,491 | +0.0693 [+0.0615, +0.0773] / +0.0723 [+0.0644, +0.0803] |
| Decision curves | ResNet1D-SE band-limited | M→G | Overall | ≥125 at p=0.43 | DL − Standard / DL − treat everyone | 10,491 | +0.0741 [+0.0660, +0.0824] / +0.0772 [+0.0688, +0.0856] |
| Decision curves | ResNet1D-SE band-limited | M→G | Overall | ≥125 at p=0.44 | DL − Standard / DL − treat everyone | 10,491 | +0.0800 [+0.0716, +0.0885] / +0.0849 [+0.0760, +0.0935] |
| Decision curves | ResNet1D-SE band-limited | M→G | Overall | ≥125 at p=0.45 | DL − Standard / DL − treat everyone | 10,491 | +0.0861 [+0.0773, +0.0947] / +0.0922 [+0.0832, +0.1012] |
| Decision curves | ResNet1D-SE band-limited | M→G | Overall | ≥125 at p=0.46 | DL − Standard / DL − treat everyone | 10,491 | +0.0919 [+0.0829, +0.1009] / +0.1005 [+0.0909, +0.1099] |
| Decision curves | ResNet1D-SE band-limited | M→G | Overall | ≥125 at p=0.47 | DL − Standard / DL − treat everyone | 10,491 | +0.0994 [+0.0900, +0.1088] / +0.1089 [+0.0988, +0.1188] |
| Decision curves | ResNet1D-SE band-limited | M→G | Overall | ≥125 at p=0.48 | DL − Standard / DL − treat everyone | 10,491 | +0.1073 [+0.0976, +0.1168] / +0.1180 [+0.1077, +0.1284] |
| Decision curves | ResNet1D-SE band-limited | M→G | Overall | ≥125 at p=0.49 | DL − Standard / DL − treat everyone | 10,491 | +0.1160 [+0.1060, +0.1259] / +0.1284 [+0.1177, +0.1393] |
| Decision curves | ResNet1D-SE band-limited | M→G | Overall | ≥125 at p=0.50 | DL − Standard / DL − treat everyone | 10,491 | +0.1237 [+0.1135, +0.1338] / +0.1395 [+0.1285, +0.1506] |
| Decision curves | ResNet1D-SE band-limited | M→G | Overall | ≥125 at p=0.51 | DL − Standard / DL − treat everyone | 10,491 | +0.1327 [+0.1220, +0.1431] / +0.1511 [+0.1396, +0.1629] |
| Decision curves | ResNet1D-SE band-limited | M→G | Overall | ≥125 at p=0.52 | DL − Standard / DL − treat everyone | 10,491 | +0.1388 [+0.1278, +0.1494] / +0.1634 [+0.1516, +0.1758] |
| Decision curves | ResNet1D-SE band-limited | M→G | Overall | ≥125 at p=0.53 | DL − Standard / DL − treat everyone | 10,491 | +0.1462 [+0.1346, +0.1575] / +0.1762 [+0.1638, +0.1891] |
| Decision curves | ResNet1D-SE band-limited | M→G | Overall | ≥125 at p=0.54 | DL − Standard / DL − treat everyone | 10,491 | +0.1534 [+0.1416, +0.1649] / +0.1876 [+0.1746, +0.2005] |
| Decision curves | ResNet1D-SE band-limited | M→G | Overall | ≥125 at p=0.55 | DL − Standard / DL − treat everyone | 10,491 | +0.1617 [+0.1496, +0.1737] / +0.2029 [+0.1896, +0.2167] |
| Decision curves | ResNet1D-SE band-limited | M→G | Overall | ≥125 at p=0.56 | DL − Standard / DL − treat everyone | 10,491 | +0.1657 [+0.1533, +0.1784] / +0.2175 [+0.2032, +0.2319] |
| Decision curves | ResNet1D-SE band-limited | M→G | Overall | ≥125 at p=0.57 | DL − Standard / DL − treat everyone | 10,491 | +0.1726 [+0.1599, +0.1848] / +0.2337 [+0.2188, +0.2489] |
| Decision curves | ResNet1D-SE band-limited | M→G | Overall | ≥125 at p=0.58 | DL − Standard / DL − treat everyone | 10,491 | +0.1784 [+0.1652, +0.1907] / +0.2503 [+0.2349, +0.2659] |
| Decision curves | ResNet1D-SE band-limited | M→G | Overall | ≥125 at p=0.59 | DL − Standard / DL − treat everyone | 10,491 | +0.1843 [+0.1709, +0.1973] / +0.2685 [+0.2527, +0.2851] |
| Decision curves | ResNet1D-SE band-limited | M→G | Overall | ≥125 at p=0.60 | DL − Standard / DL − treat everyone | 10,491 | +0.1865 [+0.1728, +0.2000] / +0.2877 [+0.2710, +0.3052] |
| Decision curves | ResNet1D-SE band-limited | G→M | Overall | ≥300 at p=0.05 | DL − Standard / DL − treat everyone | 10,437 | +0.0000 [−0.0005, +0.0005] / +0.0001 [−0.0005, +0.0005] |
| Decision curves | ResNet1D-SE band-limited | G→M | Overall | ≥300 at p=0.06 | DL − Standard / DL − treat everyone | 10,437 | +0.0007 [+0.0000, +0.0014] / +0.0004 [−0.0002, +0.0011] |
| Decision curves | ResNet1D-SE band-limited | G→M | Overall | ≥300 at p=0.07 | DL − Standard / DL − treat everyone | 10,437 | +0.0014 [+0.0005, +0.0024] / +0.0011 [+0.0002, +0.0019] |
| Decision curves | ResNet1D-SE band-limited | G→M | Overall | ≥300 at p=0.08 | DL − Standard / DL − treat everyone | 10,437 | +0.0024 [+0.0012, +0.0036] / +0.0016 [+0.0005, +0.0026] |
| Decision curves | ResNet1D-SE band-limited | G→M | Overall | ≥300 at p=0.09 | DL − Standard / DL − treat everyone | 10,437 | +0.0038 [+0.0023, +0.0053] / +0.0022 [+0.0009, +0.0035] |
| Decision curves | ResNet1D-SE band-limited | G→M | Overall | ≥300 at p=0.10 | DL − Standard / DL − treat everyone | 10,437 | +0.0058 [+0.0040, +0.0075] / +0.0036 [+0.0019, +0.0050] |
| Decision curves | ResNet1D-SE band-limited | G→M | Overall | ≥300 at p=0.11 | DL − Standard / DL − treat everyone | 10,437 | +0.0070 [+0.0049, +0.0090] / +0.0041 [+0.0022, +0.0058] |
| Decision curves | ResNet1D-SE band-limited | G→M | Overall | ≥300 at p=0.12 | DL − Standard / DL − treat everyone | 10,437 | +0.0092 [+0.0066, +0.0113] / +0.0048 [+0.0026, +0.0068] |
| Decision curves | ResNet1D-SE band-limited | G→M | Overall | ≥300 at p=0.13 | DL − Standard / DL − treat everyone | 10,437 | +0.0116 [+0.0088, +0.0141] / +0.0057 [+0.0034, +0.0079] |
| Decision curves | ResNet1D-SE band-limited | G→M | Overall | ≥300 at p=0.14 | DL − Standard / DL − treat everyone | 10,437 | +0.0140 [+0.0109, +0.0169] / +0.0074 [+0.0049, +0.0098] |
| Decision curves | ResNet1D-SE band-limited | G→M | Overall | ≥300 at p=0.15 | DL − Standard / DL − treat everyone | 10,437 | +0.0184 [+0.0152, +0.0216] / +0.0099 [+0.0072, +0.0126] |
| Decision curves | ResNet1D-SE band-limited | G→M | Overall | ≥300 at p=0.16 | DL − Standard / DL − treat everyone | 10,437 | +0.0211 [+0.0177, +0.0245] / +0.0112 [+0.0082, +0.0140] |
| Decision curves | ResNet1D-SE band-limited | G→M | Overall | ≥300 at p=0.17 | DL − Standard / DL − treat everyone | 10,437 | +0.0233 [+0.0196, +0.0270] / +0.0125 [+0.0092, +0.0155] |
| Decision curves | ResNet1D-SE band-limited | G→M | Overall | ≥300 at p=0.18 | DL − Standard / DL − treat everyone | 10,437 | +0.0274 [+0.0234, +0.0316] / +0.0148 [+0.0113, +0.0180] |
| Decision curves | ResNet1D-SE band-limited | G→M | Overall | ≥300 at p=0.19 | DL − Standard / DL − treat everyone | 10,437 | +0.0298 [+0.0254, +0.0341] / +0.0168 [+0.0129, +0.0203] |
| Decision curves | ResNet1D-SE band-limited | G→M | Overall | ≥300 at p=0.20 | DL − Standard / DL − treat everyone | 10,437 | +0.0325 [+0.0279, +0.0371] / +0.0191 [+0.0150, +0.0229] |
| Decision curves | ResNet1D-SE band-limited | G→M | Overall | ≥300 at p=0.21 | DL − Standard / DL − treat everyone | 10,437 | +0.0352 [+0.0304, +0.0400] / +0.0212 [+0.0168, +0.0253] |
| Decision curves | ResNet1D-SE band-limited | G→M | Overall | ≥300 at p=0.22 | DL − Standard / DL − treat everyone | 10,437 | +0.0373 [+0.0323, +0.0425] / +0.0240 [+0.0194, +0.0282] |
| Decision curves | ResNet1D-SE band-limited | G→M | Overall | ≥300 at p=0.23 | DL − Standard / DL − treat everyone | 10,437 | +0.0400 [+0.0349, +0.0453] / +0.0275 [+0.0227, +0.0321] |
| Decision curves | ResNet1D-SE band-limited | G→M | Overall | ≥300 at p=0.24 | DL − Standard / DL − treat everyone | 10,437 | +0.0418 [+0.0363, +0.0475] / +0.0304 [+0.0253, +0.0351] |
| Decision curves | ResNet1D-SE band-limited | G→M | Overall | ≥300 at p=0.25 | DL − Standard / DL − treat everyone | 10,437 | +0.0461 [+0.0405, +0.0519] / +0.0350 [+0.0296, +0.0398] |
| Decision curves | ResNet1D-SE band-limited | G→M | Overall | ≥300 at p=0.26 | DL − Standard / DL − treat everyone | 10,437 | +0.0485 [+0.0427, +0.0548] / +0.0381 [+0.0325, +0.0433] |
| Decision curves | ResNet1D-SE band-limited | G→M | Overall | ≥300 at p=0.27 | DL − Standard / DL − treat everyone | 10,437 | +0.0510 [+0.0451, +0.0573] / +0.0416 [+0.0358, +0.0470] |
| Decision curves | ResNet1D-SE band-limited | G→M | Overall | ≥300 at p=0.28 | DL − Standard / DL − treat everyone | 10,437 | +0.0537 [+0.0476, +0.0601] / +0.0459 [+0.0398, +0.0516] |
| Decision curves | ResNet1D-SE band-limited | G→M | Overall | ≥300 at p=0.29 | DL − Standard / DL − treat everyone | 10,437 | +0.0552 [+0.0489, +0.0617] / +0.0500 [+0.0437, +0.0558] |
| Decision curves | ResNet1D-SE band-limited | G→M | Overall | ≥300 at p=0.30 | DL − Standard / DL − treat everyone | 10,437 | +0.0606 [+0.0541, +0.0674] / +0.0552 [+0.0485, +0.0611] |
| Decision curves | ResNet1D-SE band-limited | G→M | Overall | ≥300 at p=0.31 | DL − Standard / DL − treat everyone | 10,437 | +0.0666 [+0.0601, +0.0735] / +0.0613 [+0.0546, +0.0675] |
| Decision curves | ResNet1D-SE band-limited | G→M | Overall | ≥300 at p=0.32 | DL − Standard / DL − treat everyone | 10,437 | +0.0699 [+0.0630, +0.0770] / +0.0668 [+0.0598, +0.0733] |
| Decision curves | ResNet1D-SE band-limited | G→M | Overall | ≥300 at p=0.33 | DL − Standard / DL − treat everyone | 10,437 | +0.0739 [+0.0669, +0.0814] / +0.0724 [+0.0652, +0.0790] |
| Decision curves | ResNet1D-SE band-limited | G→M | Overall | ≥300 at p=0.34 | DL − Standard / DL − treat everyone | 10,437 | +0.0780 [+0.0710, +0.0857] / +0.0776 [+0.0701, +0.0846] |
| Decision curves | ResNet1D-SE band-limited | G→M | Overall | ≥300 at p=0.35 | DL − Standard / DL − treat everyone | 10,437 | +0.0798 [+0.0725, +0.0879] / +0.0832 [+0.0754, +0.0903] |
| Decision curves | ResNet1D-SE band-limited | G→M | Overall | ≥300 at p=0.36 | DL − Standard / DL − treat everyone | 10,437 | +0.0818 [+0.0743, +0.0899] / +0.0884 [+0.0804, +0.0957] |

| Analysis | Configuration | Direction | Cohort | Cut (pg/mL) or endpoint | Model or measure | Target n | Estimate [95% CI] |
|---|---|---|---|---|---|---|---|
| Decision curves | ResNet1D-SE band-limited | G→M | Overall | ≥300 at p=0.37 | DL − Standard / DL − treat everyone | 10,437 | +0.0848 [+0.0771, +0.0932] / +0.0952 [+0.0869, +0.1028] |
| Decision curves | ResNet1D-SE band-limited | G→M | Overall | ≥300 at p=0.38 | DL − Standard / DL − treat everyone | 10,437 | +0.0866 [+0.0789, +0.0953] / +0.1011 [+0.0923, +0.1090] |
| Decision curves | ResNet1D-SE band-limited | G→M | Overall | ≥300 at p=0.39 | DL − Standard / DL − treat everyone | 10,437 | +0.0908 [+0.0828, +0.0995] / +0.1083 [+0.0993, +0.1165] |
| Decision curves | ResNet1D-SE band-limited | G→M | Overall | ≥300 at p=0.40 | DL − Standard / DL − treat everyone | 10,437 | +0.0971 [+0.0892, +0.1057] / +0.1174 [+0.1082, +0.1260] |
| Decision curves | ResNet1D-SE band-limited | G→M | Overall | ≥300 at p=0.41 | DL − Standard / DL − treat everyone | 10,437 | +0.1017 [+0.0935, +0.1105] / +0.1253 [+0.1157, +0.1341] |
| Decision curves | ResNet1D-SE band-limited | G→M | Overall | ≥300 at p=0.42 | DL − Standard / DL − treat everyone | 10,437 | +0.1049 [+0.0964, +0.1138] / +0.1342 [+0.1243, +0.1433] |
| Decision curves | ResNet1D-SE band-limited | G→M | Overall | ≥300 at p=0.43 | DL − Standard / DL − treat everyone | 10,437 | +0.1101 [+0.1014, +0.1189] / +0.1436 [+0.1335, +0.1530] |
| Decision curves | ResNet1D-SE band-limited | G→M | Overall | ≥300 at p=0.44 | DL − Standard / DL − treat everyone | 10,437 | +0.1124 [+0.1036, +0.1216] / +0.1532 [+0.1428, +0.1627] |
| Decision curves | ResNet1D-SE band-limited | G→M | Overall | ≥300 at p=0.45 | DL − Standard / DL − treat everyone | 10,437 | +0.1162 [+0.1073, +0.1255] / +0.1630 [+0.1519, +0.1729] |
| Decision curves | ResNet1D-SE band-limited | G→M | Overall | ≥300 at p=0.46 | DL − Standard / DL − treat everyone | 10,437 | +0.1205 [+0.1118, +0.1299] / +0.1729 [+0.1617, +0.1832] |
| Decision curves | ResNet1D-SE band-limited | G→M | Overall | ≥300 at p=0.47 | DL − Standard / DL − treat everyone | 10,437 | +0.1254 [+0.1165, +0.1351] / +0.1840 [+0.1727, +0.1947] |
| Decision curves | ResNet1D-SE band-limited | G→M | Overall | ≥300 at p=0.48 | DL − Standard / DL − treat everyone | 10,437 | +0.1263 [+0.1171, +0.1362] / +0.1951 [+0.1833, +0.2062] |
| Decision curves | ResNet1D-SE band-limited | G→M | Overall | ≥300 at p=0.49 | DL − Standard / DL − treat everyone | 10,437 | +0.1287 [+0.1194, +0.1390] / +0.2069 [+0.1947, +0.2182] |
| Decision curves | ResNet1D-SE band-limited | G→M | Overall | ≥300 at p=0.50 | DL − Standard / DL − treat everyone | 10,437 | +0.1310 [+0.1215, +0.1413] / +0.2198 [+0.2071, +0.2315] |
| Decision curves | ResNet1D-SE band-limited | G→M | Overall | ≥300 at p=0.51 | DL − Standard / DL − treat everyone | 10,437 | +0.1345 [+0.1250, +0.1447] / +0.2326 [+0.2196, +0.2447] |
| Decision curves | ResNet1D-SE band-limited | G→M | Overall | ≥300 at p=0.52 | DL − Standard / DL − treat everyone | 10,437 | +0.1372 [+0.1280, +0.1475] / +0.2462 [+0.2330, +0.2589] |
| Decision curves | ResNet1D-SE band-limited | G→M | Overall | ≥300 at p=0.53 | DL − Standard / DL − treat everyone | 10,437 | +0.1393 [+0.1304, +0.1495] / +0.2604 [+0.2466, +0.2734] |
| Decision curves | ResNet1D-SE band-limited | G→M | Overall | ≥300 at p=0.54 | DL − Standard / DL − treat everyone | 10,437 | +0.1424 [+0.1331, +0.1525] / +0.2766 [+0.2623, +0.2897] |
| Decision curves | ResNet1D-SE band-limited | G→M | Overall | ≥300 at p=0.55 | DL − Standard / DL − treat everyone | 10,437 | +0.1450 [+0.1352, +0.1550] / +0.2937 [+0.2789, +0.3071] |
| Decision curves | ResNet1D-SE band-limited | G→M | Overall | ≥300 at p=0.56 | DL − Standard / DL − treat everyone | 10,437 | +0.1455 [+0.1355, +0.1556] / +0.3093 [+0.2938, +0.3234] |
| Decision curves | ResNet1D-SE band-limited | G→M | Overall | ≥300 at p=0.57 | DL − Standard / DL − treat everyone | 10,437 | +0.1471 [+0.1368, +0.1577] / +0.3268 [+0.3107, +0.3412] |
| Decision curves | ResNet1D-SE band-limited | G→M | Overall | ≥300 at p=0.58 | DL − Standard / DL − treat everyone | 10,437 | +0.1501 [+0.1398, +0.1608] / +0.3474 [+0.3309, +0.3621] |
| Decision curves | ResNet1D-SE band-limited | G→M | Overall | ≥300 at p=0.59 | DL − Standard / DL − treat everyone | 10,437 | +0.1540 [+0.1433, +0.1647] / +0.3672 [+0.3502, +0.3828] |
| Decision curves | ResNet1D-SE band-limited | G→M | Overall | ≥300 at p=0.60 | DL − Standard / DL − treat everyone | 10,437 | +0.1529 [+0.1422, +0.1635] / +0.3877 [+0.3700, +0.4037] |
| Decision curves | ResNet1D-SE band-limited | M→G | Overall | ≥300 at p=0.05 | DL − Standard / DL − treat everyone | 10,491 | +0.0004 [−0.0002, +0.0011] / +0.0005 [−0.0002, +0.0011] |
| Decision curves | ResNet1D-SE band-limited | M→G | Overall | ≥300 at p=0.06 | DL − Standard / DL − treat everyone | 10,491 | +0.0015 [+0.0006, +0.0023] / +0.0015 [+0.0006, +0.0023] |
| Decision curves | ResNet1D-SE band-limited | M→G | Overall | ≥300 at p=0.07 | DL − Standard / DL − treat everyone | 10,491 | +0.0024 [+0.0013, +0.0035] / +0.0025 [+0.0014, +0.0036] |
| Decision curves | ResNet1D-SE band-limited | M→G | Overall | ≥300 at p=0.08 | DL − Standard / DL − treat everyone | 10,491 | +0.0035 [+0.0021, +0.0048] / +0.0035 [+0.0021, +0.0048] |
| Decision curves | ResNet1D-SE band-limited | M→G | Overall | ≥300 at p=0.09 | DL − Standard / DL − treat everyone | 10,491 | +0.0055 [+0.0038, +0.0071] / +0.0054 [+0.0037, +0.0070] |
| Decision curves | ResNet1D-SE band-limited | M→G | Overall | ≥300 at p=0.10 | DL − Standard / DL − treat everyone | 10,491 | +0.0079 [+0.0060, +0.0097] / +0.0077 [+0.0057, +0.0095] |
| Decision curves | ResNet1D-SE band-limited | M→G | Overall | ≥300 at p=0.11 | DL − Standard / DL − treat everyone | 10,491 | +0.0103 [+0.0082, +0.0124] / +0.0100 [+0.0079, +0.0121] |
| Decision curves | ResNet1D-SE band-limited | M→G | Overall | ≥300 at p=0.12 | DL − Standard / DL − treat everyone | 10,491 | +0.0129 [+0.0104, +0.0153] / +0.0124 [+0.0100, +0.0147] |
| Decision curves | ResNet1D-SE band-limited | M→G | Overall | ≥300 at p=0.13 | DL − Standard / DL − treat everyone | 10,491 | +0.0159 [+0.0132, +0.0184] / +0.0154 [+0.0127, +0.0178] |
| Decision curves | ResNet1D-SE band-limited | M→G | Overall | ≥300 at p=0.14 | DL − Standard / DL − treat everyone | 10,491 | +0.0182 [+0.0152, +0.0209] / +0.0178 [+0.0149, +0.0206] |
| Decision curves | ResNet1D-SE band-limited | M→G | Overall | ≥300 at p=0.15 | DL − Standard / DL − treat everyone | 10,491 | +0.0215 [+0.0183, +0.0245] / +0.0210 [+0.0179, +0.0240] |
| Decision curves | ResNet1D-SE band-limited | M→G | Overall | ≥300 at p=0.16 | DL − Standard / DL − treat everyone | 10,491 | +0.0252 [+0.0216, +0.0285] / +0.0250 [+0.0216, +0.0282] |
| Decision curves | ResNet1D-SE band-limited | M→G | Overall | ≥300 at p=0.17 | DL − Standard / DL − treat everyone | 10,491 | +0.0283 [+0.0246, +0.0318] / +0.0288 [+0.0252, +0.0322] |
| Decision curves | ResNet1D-SE band-limited | M→G | Overall | ≥300 at p=0.18 | DL − Standard / DL − treat everyone | 10,491 | +0.0317 [+0.0276, +0.0355] / +0.0324 [+0.0286, +0.0362] |
| Decision curves | ResNet1D-SE band-limited | M→G | Overall | ≥300 at p=0.19 | DL − Standard / DL − treat everyone | 10,491 | +0.0367 [+0.0325, +0.0407] / +0.0380 [+0.0339, +0.0419] |
| Decision curves | ResNet1D-SE band-limited | M→G | Overall | ≥300 at p=0.20 | DL − Standard / DL − treat everyone | 10,491 | +0.0419 [+0.0376, +0.0462] / +0.0436 [+0.0393, +0.0478] |
| Decision curves | ResNet1D-SE band-limited | M→G | Overall | ≥300 at p=0.21 | DL − Standard / DL − treat everyone | 10,491 | +0.0480 [+0.0436, +0.0525] / +0.0496 [+0.0453, +0.0539] |
| Decision curves | ResNet1D-SE band-limited | M→G | Overall | ≥300 at p=0.22 | DL − Standard / DL − treat everyone | 10,491 | +0.0525 [+0.0479, +0.0572] / +0.0550 [+0.0504, +0.0596] |
| Decision curves | ResNet1D-SE band-limited | M→G | Overall | ≥300 at p=0.23 | DL − Standard / DL − treat everyone | 10,491 | +0.0581 [+0.0532, +0.0629] / +0.0616 [+0.0568, +0.0664] |
| Decision curves | ResNet1D-SE band-limited | M→G | Overall | ≥300 at p=0.24 | DL − Standard / DL − treat everyone | 10,491 | +0.0625 [+0.0574, +0.0675] / +0.0672 [+0.0619, +0.0723] |
| Decision curves | ResNet1D-SE band-limited | M→G | Overall | ≥300 at p=0.25 | DL − Standard / DL − treat everyone | 10,491 | +0.0663 [+0.0608, +0.0717] / +0.0727 [+0.0672, +0.0781] |
| Decision curves | ResNet1D-SE band-limited | M→G | Overall | ≥300 at p=0.26 | DL − Standard / DL − treat everyone | 10,491 | +0.0712 [+0.0655, +0.0768] / +0.0796 [+0.0740, +0.0853] |
| Decision curves | ResNet1D-SE band-limited | M→G | Overall | ≥300 at p=0.27 | DL − Standard / DL − treat everyone | 10,491 | +0.0765 [+0.0708, +0.0823] / +0.0878 [+0.0820, +0.0939] |
| Decision curves | ResNet1D-SE band-limited | M→G | Overall | ≥300 at p=0.28 | DL − Standard / DL − treat everyone | 10,491 | +0.0815 [+0.0756, +0.0875] / +0.0952 [+0.0890, +0.1014] |
| Decision curves | ResNet1D-SE band-limited | M→G | Overall | ≥300 at p=0.29 | DL − Standard / DL − treat everyone | 10,491 | +0.0866 [+0.0805, +0.0927] / +0.1036 [+0.0973, +0.1100] |
| Decision curves | ResNet1D-SE band-limited | M→G | Overall | ≥300 at p=0.30 | DL − Standard / DL − treat everyone | 10,491 | +0.0921 [+0.0857, +0.0984] / +0.1121 [+0.1055, +0.1188] |
| Decision curves | ResNet1D-SE band-limited | M→G | Overall | ≥300 at p=0.31 | DL − Standard / DL − treat everyone | 10,491 | +0.0971 [+0.0906, +0.1036] / +0.1209 [+0.1142, +0.1278] |
| Decision curves | ResNet1D-SE band-limited | M→G | Overall | ≥300 at p=0.32 | DL − Standard / DL − treat everyone | 10,491 | +0.1007 [+0.0939, +0.1075] / +0.1297 [+0.1225, +0.1367] |
| Decision curves | ResNet1D-SE band-limited | M→G | Overall | ≥300 at p=0.33 | DL − Standard / DL − treat everyone | 10,491 | +0.1058 [+0.0987, +0.1125] / +0.1397 [+0.1324, +0.1470] |

| Analysis | Configuration | Direction | Cohort | Cut (pg/mL) or endpoint | Model or measure | Target n | Estimate [95% CI] |
|---|---|---|---|---|---|---|---|
| Decision curves | ResNet1D-SE band-limited | M→G | Overall | ≥300 at p=0.34 | DL − Standard / DL − treat everyone | 10,491 | +0.1113 [+0.1041, +0.1184] / +0.1511 [+0.1433, +0.1586] |
| Decision curves | ResNet1D-SE band-limited | M→G | Overall | ≥300 at p=0.35 | DL − Standard / DL − treat everyone | 10,491 | +0.1146 [+0.1071, +0.1218] / +0.1616 [+0.1536, +0.1695] |
| Decision curves | ResNet1D-SE band-limited | M→G | Overall | ≥300 at p=0.36 | DL − Standard / DL − treat everyone | 10,491 | +0.1191 [+0.1117, +0.1263] / +0.1741 [+0.1659, +0.1822] |
| Decision curves | ResNet1D-SE band-limited | M→G | Overall | ≥300 at p=0.37 | DL − Standard / DL − treat everyone | 10,491 | +0.1213 [+0.1138, +0.1290] / +0.1850 [+0.1766, +0.1934] |
| Decision curves | ResNet1D-SE band-limited | M→G | Overall | ≥300 at p=0.38 | DL − Standard / DL − treat everyone | 10,491 | +0.1229 [+0.1149, +0.1306] / +0.1968 [+0.1881, +0.2056] |
| Decision curves | ResNet1D-SE band-limited | M→G | Overall | ≥300 at p=0.39 | DL − Standard / DL − treat everyone | 10,491 | +0.1242 [+0.1159, +0.1320] / +0.2094 [+0.2006, +0.2186] |
| Decision curves | ResNet1D-SE band-limited | M→G | Overall | ≥300 at p=0.40 | DL − Standard / DL − treat everyone | 10,491 | +0.1279 [+0.1197, +0.1360] / +0.2219 [+0.2128, +0.2312] |
| Decision curves | ResNet1D-SE band-limited | M→G | Overall | ≥300 at p=0.41 | DL − Standard / DL − treat everyone | 10,491 | +0.1306 [+0.1224, +0.1385] / +0.2365 [+0.2271, +0.2464] |
| Decision curves | ResNet1D-SE band-limited | M→G | Overall | ≥300 at p=0.42 | DL − Standard / DL − treat everyone | 10,491 | +0.1332 [+0.1245, +0.1414] / +0.2511 [+0.2415, +0.2612] |
| Decision curves | ResNet1D-SE band-limited | M→G | Overall | ≥300 at p=0.43 | DL − Standard / DL − treat everyone | 10,491 | +0.1336 [+0.1249, +0.1422] / +0.2663 [+0.2563, +0.2769] |
| Decision curves | ResNet1D-SE band-limited | M→G | Overall | ≥300 at p=0.44 | DL − Standard / DL − treat everyone | 10,491 | +0.1334 [+0.1246, +0.1421] / +0.2814 [+0.2709, +0.2924] |
| Decision curves | ResNet1D-SE band-limited | M→G | Overall | ≥300 at p=0.45 | DL − Standard / DL − treat everyone | 10,491 | +0.1361 [+0.1272, +0.1452] / +0.2982 [+0.2875, +0.3096] |
| Decision curves | ResNet1D-SE band-limited | M→G | Overall | ≥300 at p=0.46 | DL − Standard / DL − treat everyone | 10,491 | +0.1381 [+0.1290, +0.1474] / +0.3146 [+0.3032, +0.3263] |
| Decision curves | ResNet1D-SE band-limited | M→G | Overall | ≥300 at p=0.47 | DL − Standard / DL − treat everyone | 10,491 | +0.1429 [+0.1335, +0.1521] / +0.3342 [+0.3227, +0.3463] |
| Decision curves | ResNet1D-SE band-limited | M→G | Overall | ≥300 at p=0.48 | DL − Standard / DL − treat everyone | 10,491 | +0.1433 [+0.1335, +0.1527] / +0.3530 [+0.3409, +0.3658] |
| Decision curves | ResNet1D-SE band-limited | M→G | Overall | ≥300 at p=0.49 | DL − Standard / DL − treat everyone | 10,491 | +0.1420 [+0.1323, +0.1515] / +0.3718 [+0.3593, +0.3852] |
| Decision curves | ResNet1D-SE band-limited | M→G | Overall | ≥300 at p=0.50 | DL − Standard / DL − treat everyone | 10,491 | +0.1417 [+0.1318, +0.1517] / +0.3911 [+0.3781, +0.4049] |
| Decision curves | ResNet1D-SE band-limited | M→G | Overall | ≥300 at p=0.51 | DL − Standard / DL − treat everyone | 10,491 | +0.1431 [+0.1329, +0.1525] / +0.4121 [+0.3991, +0.4265] |
| Decision curves | ResNet1D-SE band-limited | M→G | Overall | ≥300 at p=0.52 | DL − Standard / DL − treat everyone | 10,491 | +0.1458 [+0.1354, +0.1554] / +0.4352 [+0.4218, +0.4498] |
| Decision curves | ResNet1D-SE band-limited | M→G | Overall | ≥300 at p=0.53 | DL − Standard / DL − treat everyone | 10,491 | +0.1456 [+0.1353, +0.1557] / +0.4579 [+0.4437, +0.4729] |
| Decision curves | ResNet1D-SE band-limited | M→G | Overall | ≥300 at p=0.54 | DL − Standard / DL − treat everyone | 10,491 | +0.1498 [+0.1391, +0.1598] / +0.4840 [+0.4693, +0.4993] |
| Decision curves | ResNet1D-SE band-limited | M→G | Overall | ≥300 at p=0.55 | DL − Standard / DL − treat everyone | 10,491 | +0.1491 [+0.1384, +0.1597] / +0.5092 [+0.4940, +0.5251] |
| Decision curves | ResNet1D-SE band-limited | M→G | Overall | ≥300 at p=0.56 | DL − Standard / DL − treat everyone | 10,491 | +0.1484 [+0.1378, +0.1590] / +0.5361 [+0.5204, +0.5527] |
| Decision curves | ResNet1D-SE band-limited | M→G | Overall | ≥300 at p=0.57 | DL − Standard / DL − treat everyone | 10,491 | +0.1469 [+0.1361, +0.1576] / +0.5638 [+0.5473, +0.5809] |
| Decision curves | ResNet1D-SE band-limited | M→G | Overall | ≥300 at p=0.58 | DL − Standard / DL − treat everyone | 10,491 | +0.1500 [+0.1388, +0.1603] / +0.5946 [+0.5777, +0.6123] |
| Decision curves | ResNet1D-SE band-limited | M→G | Overall | ≥300 at p=0.59 | DL − Standard / DL − treat everyone | 10,491 | +0.1496 [+0.1383, +0.1606] / +0.6275 [+0.6098, +0.6456] |
| Decision curves | ResNet1D-SE band-limited | M→G | Overall | ≥300 at p=0.60 | DL − Standard / DL − treat everyone | 10,491 | +0.1471 [+0.1354, +0.1582] / +0.6594 [+0.6413, +0.6784] |

Operating-point values are proportions. Sensitivity goals are set in source out-of-fold predictions. Calibration coefficients describe the target predictions. Platt calibration was fitted on source out-of-fold predictions. Decision-curve rows report paired net benefit differences in the overall cohort by threshold probability p. The comparators are Standard ECG and the strategy that classifies everyone as elevated, in that order. This table shows band-limited ResNet1D-SE. Supplementary Data 1 contains the expanded table with results for the four network configurations where available.

**Supplementary Table S18.** Echocardiographic congestion, incremental discrimination and NYHA trend.

| Analysis | Configuration | Direction | Cohort | Label or class | Measure | Target n | Prevalence | Estimate [95% CI] or P |
|---|---|---|---|---|---|---|---|---|
| Echo consistency | ResNet1D-SE band-limited | G→M | Overall | SPAP ≥35 mmHg | DL score AUROC | 10,437 | 24.1% | 0.783 [0.772, 0.793] |
| Echo consistency | ResNet1D-SE band-limited | G→M | Overall | SPAP ≥35 mmHg | DL multi-output AUROC | 10,437 | 24.1% | 0.815 [0.805, 0.825] |
| Assay-matched | ResNet1D-SE band-limited | G→M | Overall | SPAP ≥35 mmHg | DL score AUROC | 10,437 | 24.1% | 0.783 [0.772, 0.793] |
| Assay-matched | ResNet1D-SE band-limited | G→M | Overall | SPAP ≥35 mmHg | Measured NT-proBNP AUROC | 10,437 | 24.1% | 0.782 [0.772, 0.792] |
| Assay-matched | ResNet1D-SE band-limited | G→M | Overall | SPAP ≥35 mmHg | DL score − measured NT-proBNP ΔAUROC | 10,437 | 24.1% | +0.000 [−0.008, +0.008] |
| Echo consistency | ResNet1D-SE band-limited | G→M | Overall | SPAP ≥40 mmHg | DL score AUROC | 10,437 | 18.2% | 0.801 [0.790, 0.811] |
| Echo consistency | ResNet1D-SE band-limited | G→M | Overall | SPAP ≥40 mmHg | DL multi-output AUROC | 10,437 | 18.2% | 0.836 [0.825, 0.846] |
| Assay-matched | ResNet1D-SE band-limited | G→M | Overall | SPAP ≥40 mmHg | DL score AUROC | 10,437 | 18.2% | 0.801 [0.790, 0.811] |
| Assay-matched | ResNet1D-SE band-limited | G→M | Overall | SPAP ≥40 mmHg | Measured NT-proBNP AUROC | 10,437 | 18.2% | 0.798 [0.788, 0.809] |
| Assay-matched | ResNet1D-SE band-limited | G→M | Overall | SPAP ≥40 mmHg | DL score − measured NT-proBNP ΔAUROC | 10,437 | 18.2% | +0.002 [−0.006, +0.011] |
| Echo consistency | ResNet1D-SE band-limited | G→M | Overall | TR Vmax >2.8 m/s | DL score AUROC | 10,437 | 16.9% | 0.800 [0.788, 0.810] |
| Echo consistency | ResNet1D-SE band-limited | G→M | Overall | TR Vmax >2.8 m/s | DL multi-output AUROC | 10,437 | 16.9% | 0.831 [0.820, 0.841] |
| Assay-matched | ResNet1D-SE band-limited | G→M | Overall | TR Vmax >2.8 m/s | DL score AUROC | 10,437 | 16.9% | 0.800 [0.788, 0.810] |
| Assay-matched | ResNet1D-SE band-limited | G→M | Overall | TR Vmax >2.8 m/s | Measured NT-proBNP AUROC | 10,437 | 16.9% | 0.797 [0.786, 0.808] |
| Assay-matched | ResNet1D-SE band-limited | G→M | Overall | TR Vmax >2.8 m/s | DL score − measured NT-proBNP ΔAUROC | 10,437 | 16.9% | +0.003 [−0.007, +0.012] |
| Echo consistency | ResNet1D-SE band-limited | G→M | Overall | Enlarged LAD | DL score AUROC | 10,437 | 31.6% | 0.749 [0.739, 0.758] |

| Analysis | Configuration | Direction | Cohort | Label or class | Measure | Target n | Prevalence | Estimate [95% CI] or P |
|---|---|---|---|---|---|---|---|---|
| Echo consistency | ResNet1D-SE band-limited | G→M | Overall | Enlarged LAD | DL multi-output AUROC | 10,437 | 31.6% | 0.771 [0.762, 0.781] |
| Assay-matched | ResNet1D-SE band-limited | G→M | Overall | Enlarged LAD | DL score AUROC | 10,437 | 31.6% | 0.749 [0.739, 0.759] |
| Assay-matched | ResNet1D-SE band-limited | G→M | Overall | Enlarged LAD | Measured NT-proBNP AUROC | 10,437 | 31.6% | 0.743 [0.734, 0.753] |
| Assay-matched | ResNet1D-SE band-limited | G→M | Overall | Enlarged LAD | DL score − measured NT-proBNP ΔAUROC | 10,437 | 31.6% | +0.006 [−0.001, +0.013] |
| Echo consistency | ResNet1D-SE band-limited | G→M | Overall | Mitral E/A ≥2 | DL score AUROC | 10,437 | 8.7% | 0.794 [0.779, 0.809] |
| Echo consistency | ResNet1D-SE band-limited | G→M | Overall | Mitral E/A ≥2 | DL multi-output AUROC | 10,437 | 8.7% | 0.814 [0.799, 0.829] |
| Assay-matched | ResNet1D-SE band-limited | G→M | Overall | Mitral E/A ≥2 | DL score AUROC | 10,437 | 8.7% | 0.794 [0.779, 0.809] |
| Assay-matched | ResNet1D-SE band-limited | G→M | Overall | Mitral E/A ≥2 | Measured NT-proBNP AUROC | 10,437 | 8.7% | 0.779 [0.766, 0.792] |
| Assay-matched | ResNet1D-SE band-limited | G→M | Overall | Mitral E/A ≥2 | DL score − measured NT-proBNP ΔAUROC | 10,437 | 8.7% | +0.015 [+0.004, +0.027] |
| Echo consistency | ResNet1D-SE band-limited | G→M | Overall | Backward congestion composite | DL score AUROC | 10,437 | 21.5% | 0.798 [0.787, 0.808] |
| Echo consistency | ResNet1D-SE band-limited | G→M | Overall | Backward congestion composite | DL multi-output AUROC | 10,437 | 21.5% | 0.828 [0.819, 0.838] |
| Assay-matched | ResNet1D-SE band-limited | G→M | Overall | Backward congestion composite | DL score AUROC | 10,437 | 21.5% | 0.798 [0.788, 0.808] |
| Assay-matched | ResNet1D-SE band-limited | G→M | Overall | Backward congestion composite | Measured NT-proBNP AUROC | 10,437 | 21.5% | 0.792 [0.782, 0.802] |
| Assay-matched | ResNet1D-SE band-limited | G→M | Overall | Backward congestion composite | DL score − measured NT-proBNP ΔAUROC | 10,437 | 21.5% | +0.005 [−0.003, +0.013] |
| Echo consistency | ResNet1D-SE band-limited | G→M | Preserved EF | SPAP ≥35 mmHg | DL score AUROC | 7,881 | 17.8% | 0.744 [0.730, 0.760] |
| Echo consistency | ResNet1D-SE band-limited | G→M | Preserved EF | SPAP ≥35 mmHg | DL multi-output AUROC | 7,881 | 17.8% | 0.789 [0.776, 0.803] |
| Assay-matched | ResNet1D-SE band-limited | G→M | Preserved EF | SPAP ≥35 mmHg | DL score AUROC | 7,881 | 17.8% | 0.744 [0.729, 0.759] |
| Assay-matched | ResNet1D-SE band-limited | G→M | Preserved EF | SPAP ≥35 mmHg | Measured NT-proBNP AUROC | 7,881 | 17.8% | 0.756 [0.742, 0.770] |
| Assay-matched | ResNet1D-SE band-limited | G→M | Preserved EF | SPAP ≥35 mmHg | DL score − measured NT-proBNP ΔAUROC | 7,881 | 17.8% | −0.011 [−0.024, +0.001] |
| Echo consistency | ResNet1D-SE band-limited | G→M | Preserved EF | SPAP ≥40 mmHg | DL score AUROC | 7,881 | 12.8% | 0.774 [0.757, 0.789] |
| Echo consistency | ResNet1D-SE band-limited | G→M | Preserved EF | SPAP ≥40 mmHg | DL multi-output AUROC | 7,881 | 12.8% | 0.823 [0.808, 0.837] |
| Assay-matched | ResNet1D-SE band-limited | G→M | Preserved EF | SPAP ≥40 mmHg | DL score AUROC | 7,881 | 12.8% | 0.774 [0.757, 0.790] |
| Assay-matched | ResNet1D-SE band-limited | G→M | Preserved EF | SPAP ≥40 mmHg | Measured NT-proBNP AUROC | 7,881 | 12.8% | 0.779 [0.763, 0.793] |
| Assay-matched | ResNet1D-SE band-limited | G→M | Preserved EF | SPAP ≥40 mmHg | DL score − measured NT-proBNP ΔAUROC | 7,881 | 12.8% | −0.005 [−0.020, +0.008] |
| Echo consistency | ResNet1D-SE band-limited | G→M | Preserved EF | TR Vmax >2.8 m/s | DL score AUROC | 7,881 | 12.1% | 0.782 [0.767, 0.798] |
| Echo consistency | ResNet1D-SE band-limited | G→M | Preserved EF | TR Vmax >2.8 m/s | DL multi-output AUROC | 7,881 | 12.1% | 0.827 [0.813, 0.841] |
| Assay-matched | ResNet1D-SE band-limited | G→M | Preserved EF | TR Vmax >2.8 m/s | DL score AUROC | 7,881 | 12.1% | 0.782 [0.767, 0.797] |
| Assay-matched | ResNet1D-SE band-limited | G→M | Preserved EF | TR Vmax >2.8 m/s | Measured NT-proBNP AUROC | 7,881 | 12.1% | 0.784 [0.770, 0.799] |
| Assay-matched | ResNet1D-SE band-limited | G→M | Preserved EF | TR Vmax >2.8 m/s | DL score − measured NT-proBNP ΔAUROC | 7,881 | 12.1% | −0.002 [−0.015, +0.012] |
| Echo consistency | ResNet1D-SE band-limited | G→M | Preserved EF | Enlarged LAD | DL score AUROC | 7,881 | 22.2% | 0.685 [0.671, 0.699] |
| Echo consistency | ResNet1D-SE band-limited | G→M | Preserved EF | Enlarged LAD | DL multi-output AUROC | 7,881 | 22.2% | 0.716 [0.702, 0.730] |
| Assay-matched | ResNet1D-SE band-limited | G→M | Preserved EF | Enlarged LAD | DL score AUROC | 7,881 | 22.2% | 0.685 [0.670, 0.699] |
| Assay-matched | ResNet1D-SE band-limited | G→M | Preserved EF | Enlarged LAD | Measured NT-proBNP AUROC | 7,881 | 22.2% | 0.704 [0.691, 0.717] |
| Assay-matched | ResNet1D-SE band-limited | G→M | Preserved EF | Enlarged LAD | DL score − measured NT-proBNP ΔAUROC | 7,881 | 22.2% | −0.019 [−0.030, −0.008] |
| Echo consistency | ResNet1D-SE band-limited | G→M | Preserved EF | Mitral E/A ≥2 | DL score AUROC | 7,881 | 3.6% | 0.704 [0.670, 0.736] |
| Echo consistency | ResNet1D-SE band-limited | G→M | Preserved EF | Mitral E/A ≥2 | DL multi-output AUROC | 7,881 | 3.6% | 0.700 [0.665, 0.735] |
| Assay-matched | ResNet1D-SE band-limited | G→M | Preserved EF | Mitral E/A ≥2 | DL score AUROC | 7,881 | 3.6% | 0.704 [0.669, 0.736] |
| Assay-matched | ResNet1D-SE band-limited | G→M | Preserved EF | Mitral E/A ≥2 | Measured NT-proBNP AUROC | 7,881 | 3.6% | 0.736 [0.706, 0.762] |
| Assay-matched | ResNet1D-SE band-limited | G→M | Preserved EF | Mitral E/A ≥2 | DL score − measured NT-proBNP ΔAUROC | 7,881 | 3.6% | −0.032 [−0.056, −0.009] |
| Echo consistency | ResNet1D-SE band-limited | G→M | Preserved EF | Backward congestion composite | DL score AUROC | 7,881 | 14.5% | 0.751 [0.736, 0.766] |
| Echo consistency | ResNet1D-SE band-limited | G→M | Preserved EF | Backward congestion composite | DL multi-output AUROC | 7,881 | 14.5% | 0.792 [0.777, 0.806] |
| Assay-matched | ResNet1D-SE band-limited | G→M | Preserved EF | Backward congestion composite | DL score AUROC | 7,881 | 14.5% | 0.751 [0.735, 0.766] |
| Assay-matched | ResNet1D-SE band-limited | G→M | Preserved EF | Backward congestion composite | Measured NT-proBNP AUROC | 7,881 | 14.5% | 0.766 [0.751, 0.780] |
| Assay-matched | ResNet1D-SE band-limited | G→M | Preserved EF | Backward congestion composite | DL score − measured NT-proBNP ΔAUROC | 7,881 | 14.5% | −0.014 [−0.027, −0.002] |
| Echo consistency | ResNet1D-SE band-limited | M→G | Overall | SPAP ≥35 mmHg | DL score AUROC | 10,491 | 14.2% | 0.805 [0.793, 0.818] |
| Echo consistency | ResNet1D-SE band-limited | M→G | Overall | SPAP ≥35 mmHg | DL multi-output AUROC | 10,491 | 14.2% | 0.836 [0.824, 0.847] |
| Assay-matched | ResNet1D-SE band-limited | M→G | Overall | SPAP ≥35 mmHg | DL score AUROC | 10,491 | 14.2% | 0.805 [0.793, 0.818] |
| Assay-matched | ResNet1D-SE band-limited | M→G | Overall | SPAP ≥35 mmHg | Measured NT-proBNP AUROC | 10,491 | 14.2% | 0.830 [0.819, 0.841] |
| Assay-matched | ResNet1D-SE band-limited | M→G | Overall | SPAP ≥35 mmHg | DL score − measured NT-proBNP ΔAUROC | 10,491 | 14.2% | −0.025 [−0.033, −0.016] |
| Echo consistency | ResNet1D-SE band-limited | M→G | Overall | SPAP ≥40 mmHg | DL score AUROC | 10,491 | 9.6% | 0.837 [0.824, 0.850] |
| Echo consistency | ResNet1D-SE band-limited | M→G | Overall | SPAP ≥40 mmHg | DL multi-output AUROC | 10,491 | 9.6% | 0.868 [0.856, 0.880] |
| Assay-matched | ResNet1D-SE band-limited | M→G | Overall | SPAP ≥40 mmHg | DL score AUROC | 10,491 | 9.6% | 0.837 [0.823, 0.849] |
| Assay-matched | ResNet1D-SE band-limited | M→G | Overall | SPAP ≥40 mmHg | Measured NT-proBNP AUROC | 10,491 | 9.6% | 0.857 [0.845, 0.869] |

| Analysis | Configuration | Direction | Cohort | Label or class | Measure | Target n | Prevalence | Estimate [95% CI] or P |
|---|---|---|---|---|---|---|---|---|
| Assay-matched | ResNet1D-SE band-limited | M→G | Overall | SPAP ≥40 mmHg | DL score − measured NT-proBNP ΔAUROC | 10,491 | 9.6% | −0.021 [−0.031, −0.011] |
| Echo consistency | ResNet1D-SE band-limited | M→G | Overall | TR Vmax >2.8 m/s | DL score AUROC | 10,491 | 9.1% | 0.833 [0.819, 0.846] |
| Echo consistency | ResNet1D-SE band-limited | M→G | Overall | TR Vmax >2.8 m/s | DL multi-output AUROC | 10,491 | 9.1% | 0.861 [0.848, 0.873] |
| Assay-matched | ResNet1D-SE band-limited | M→G | Overall | TR Vmax >2.8 m/s | DL score AUROC | 10,491 | 9.1% | 0.833 [0.819, 0.846] |
| Assay-matched | ResNet1D-SE band-limited | M→G | Overall | TR Vmax >2.8 m/s | Measured NT-proBNP AUROC | 10,491 | 9.1% | 0.855 [0.843, 0.866] |
| Assay-matched | ResNet1D-SE band-limited | M→G | Overall | TR Vmax >2.8 m/s | DL score − measured NT-proBNP ΔAUROC | 10,491 | 9.1% | −0.022 [−0.033, −0.012] |
| Echo consistency | ResNet1D-SE band-limited | M→G | Overall | Enlarged LAD | DL score AUROC | 10,491 | 23.3% | 0.764 [0.753, 0.776] |
| Echo consistency | ResNet1D-SE band-limited | M→G | Overall | Enlarged LAD | DL multi-output AUROC | 10,491 | 23.3% | 0.791 [0.781, 0.801] |
| Assay-matched | ResNet1D-SE band-limited | M→G | Overall | Enlarged LAD | DL score AUROC | 10,491 | 23.3% | 0.764 [0.753, 0.775] |
| Assay-matched | ResNet1D-SE band-limited | M→G | Overall | Enlarged LAD | Measured NT-proBNP AUROC | 10,491 | 23.3% | 0.767 [0.757, 0.778] |
| Assay-matched | ResNet1D-SE band-limited | M→G | Overall | Enlarged LAD | DL score − measured NT-proBNP ΔAUROC | 10,491 | 23.3% | −0.003 [−0.010, +0.006] |
| Echo consistency | ResNet1D-SE band-limited | M→G | Overall | Mitral E/A ≥2 | DL score AUROC | 10,490 | 4.6% | 0.845 [0.825, 0.863] |
| Echo consistency | ResNet1D-SE band-limited | M→G | Overall | Mitral E/A ≥2 | DL multi-output AUROC | 10,490 | 4.6% | 0.861 [0.843, 0.878] |
| Assay-matched | ResNet1D-SE band-limited | M→G | Overall | Mitral E/A ≥2 | DL score AUROC | 10,490 | 4.6% | 0.845 [0.827, 0.863] |
| Assay-matched | ResNet1D-SE band-limited | M→G | Overall | Mitral E/A ≥2 | Measured NT-proBNP AUROC | 10,490 | 4.6% | 0.835 [0.819, 0.851] |
| Assay-matched | ResNet1D-SE band-limited | M→G | Overall | Mitral E/A ≥2 | DL score − measured NT-proBNP ΔAUROC | 10,490 | 4.6% | +0.010 [−0.004, +0.024] |
| Echo consistency | ResNet1D-SE band-limited | M→G | Overall | Backward congestion composite | DL score AUROC | 10,491 | 10.1% | 0.844 [0.832, 0.856] |
| Echo consistency | ResNet1D-SE band-limited | M→G | Overall | Backward congestion composite | DL multi-output AUROC | 10,491 | 10.1% | 0.874 [0.864, 0.884] |
| Assay-matched | ResNet1D-SE band-limited | M→G | Overall | Backward congestion composite | DL score AUROC | 10,491 | 10.1% | 0.844 [0.832, 0.856] |
| Assay-matched | ResNet1D-SE band-limited | M→G | Overall | Backward congestion composite | Measured NT-proBNP AUROC | 10,491 | 10.1% | 0.863 [0.852, 0.873] |
| Assay-matched | ResNet1D-SE band-limited | M→G | Overall | Backward congestion composite | DL score − measured NT-proBNP ΔAUROC | 10,491 | 10.1% | −0.018 [−0.028, −0.009] |
| Echo consistency | ResNet1D-SE band-limited | M→G | Preserved EF | SPAP ≥35 mmHg | DL score AUROC | 8,691 | 10.3% | 0.773 [0.756, 0.790] |
| Echo consistency | ResNet1D-SE band-limited | M→G | Preserved EF | SPAP ≥35 mmHg | DL multi-output AUROC | 8,691 | 10.3% | 0.806 [0.790, 0.822] |
| Assay-matched | ResNet1D-SE band-limited | M→G | Preserved EF | SPAP ≥35 mmHg | DL score AUROC | 8,691 | 10.3% | 0.773 [0.757, 0.789] |
| Assay-matched | ResNet1D-SE band-limited | M→G | Preserved EF | SPAP ≥35 mmHg | Measured NT-proBNP AUROC | 8,691 | 10.3% | 0.805 [0.790, 0.820] |
| Assay-matched | ResNet1D-SE band-limited | M→G | Preserved EF | SPAP ≥35 mmHg | DL score − measured NT-proBNP ΔAUROC | 8,691 | 10.3% | −0.032 [−0.045, −0.018] |
| Echo consistency | ResNet1D-SE band-limited | M→G | Preserved EF | SPAP ≥40 mmHg | DL score AUROC | 8,691 | 6.4% | 0.810 [0.790, 0.828] |
| Echo consistency | ResNet1D-SE band-limited | M→G | Preserved EF | SPAP ≥40 mmHg | DL multi-output AUROC | 8,691 | 6.4% | 0.847 [0.829, 0.864] |
| Assay-matched | ResNet1D-SE band-limited | M→G | Preserved EF | SPAP ≥40 mmHg | DL score AUROC | 8,691 | 6.4% | 0.810 [0.789, 0.828] |
| Assay-matched | ResNet1D-SE band-limited | M→G | Preserved EF | SPAP ≥40 mmHg | Measured NT-proBNP AUROC | 8,691 | 6.4% | 0.837 [0.820, 0.855] |
| Assay-matched | ResNet1D-SE band-limited | M→G | Preserved EF | SPAP ≥40 mmHg | DL score − measured NT-proBNP ΔAUROC | 8,691 | 6.4% | −0.028 [−0.044, −0.012] |
| Echo consistency | ResNet1D-SE band-limited | M→G | Preserved EF | TR Vmax >2.8 m/s | DL score AUROC | 8,691 | 6.2% | 0.814 [0.794, 0.831] |
| Echo consistency | ResNet1D-SE band-limited | M→G | Preserved EF | TR Vmax >2.8 m/s | DL multi-output AUROC | 8,691 | 6.2% | 0.846 [0.827, 0.863] |
| Assay-matched | ResNet1D-SE band-limited | M→G | Preserved EF | TR Vmax >2.8 m/s | DL score AUROC | 8,691 | 6.2% | 0.814 [0.795, 0.832] |
| Assay-matched | ResNet1D-SE band-limited | M→G | Preserved EF | TR Vmax >2.8 m/s | Measured NT-proBNP AUROC | 8,691 | 6.2% | 0.840 [0.822, 0.856] |
| Assay-matched | ResNet1D-SE band-limited | M→G | Preserved EF | TR Vmax >2.8 m/s | DL score − measured NT-proBNP ΔAUROC | 8,691 | 6.2% | −0.026 [−0.042, −0.010] |
| Echo consistency | ResNet1D-SE band-limited | M→G | Preserved EF | Enlarged LAD | DL score AUROC | 8,691 | 16.7% | 0.700 [0.684, 0.715] |
| Echo consistency | ResNet1D-SE band-limited | M→G | Preserved EF | Enlarged LAD | DL multi-output AUROC | 8,691 | 16.7% | 0.747 [0.733, 0.760] |
| Assay-matched | ResNet1D-SE band-limited | M→G | Preserved EF | Enlarged LAD | DL score AUROC | 8,691 | 16.7% | 0.700 [0.685, 0.715] |
| Assay-matched | ResNet1D-SE band-limited | M→G | Preserved EF | Enlarged LAD | Measured NT-proBNP AUROC | 8,691 | 16.7% | 0.718 [0.703, 0.732] |
| Assay-matched | ResNet1D-SE band-limited | M→G | Preserved EF | Enlarged LAD | DL score − measured NT-proBNP ΔAUROC | 8,691 | 16.7% | −0.018 [−0.031, −0.005] |
| Echo consistency | ResNet1D-SE band-limited | M→G | Preserved EF | Mitral E/A ≥2 | DL score AUROC | 8,690 | 1.8% | 0.754 [0.712, 0.795] |
| Echo consistency | ResNet1D-SE band-limited | M→G | Preserved EF | Mitral E/A ≥2 | DL multi-output AUROC | 8,690 | 1.8% | 0.780 [0.739, 0.819] |
| Assay-matched | ResNet1D-SE band-limited | M→G | Preserved EF | Mitral E/A ≥2 | DL score AUROC | 8,690 | 1.8% | 0.754 [0.712, 0.796] |
| Assay-matched | ResNet1D-SE band-limited | M→G | Preserved EF | Mitral E/A ≥2 | Measured NT-proBNP AUROC | 8,690 | 1.8% | 0.779 [0.741, 0.815] |
| Assay-matched | ResNet1D-SE band-limited | M→G | Preserved EF | Mitral E/A ≥2 | DL score − measured NT-proBNP ΔAUROC | 8,690 | 1.8% | −0.025 [−0.059, +0.007] |
| Echo consistency | ResNet1D-SE band-limited | M→G | Preserved EF | Backward congestion composite | DL score AUROC | 8,691 | 6.2% | 0.807 [0.787, 0.826] |
| Echo consistency | ResNet1D-SE band-limited | M→G | Preserved EF | Backward congestion composite | DL multi-output AUROC | 8,691 | 6.2% | 0.854 [0.837, 0.870] |
| Assay-matched | ResNet1D-SE band-limited | M→G | Preserved EF | Backward congestion composite | DL score AUROC | 8,691 | 6.2% | 0.807 [0.788, 0.826] |
| Assay-matched | ResNet1D-SE band-limited | M→G | Preserved EF | Backward congestion composite | Measured NT-proBNP AUROC | 8,691 | 6.2% | 0.842 [0.826, 0.859] |
| Assay-matched | ResNet1D-SE band-limited | M→G | Preserved EF | Backward congestion composite | DL score − measured NT-proBNP ΔAUROC | 8,691 | 6.2% | −0.035 [−0.052, −0.018] |
| Increment | ResNet1D-SE band-limited | G→M | Overall | SPAP ≥35 mmHg | ΔAUROC | 10,437 | 24.1% | +0.051 [+0.046, +0.056] |
| Increment | ResNet1D-SE band-limited | G→M | Overall | SPAP ≥35 mmHg | Continuous NRI | 10,437 | — | +0.548 [+0.507, +0.588] |

| Analysis | Configuration | Direction | Cohort | Label or class | Measure | Target n | Prevalence | Estimate [95% CI] or P |
|---|---|---|---|---|---|---|---|---|
| Increment | ResNet1D-SE band-limited | G→M | Overall | SPAP ≥35 mmHg | IDI | 10,437 | — | +0.118 [+0.109, +0.125] |
| Increment | ResNet1D-SE band-limited | G→M | Overall | SPAP ≥35 mmHg | NRI, event component | 10,437 | — | +0.309 [+0.272, +0.347] |
| Increment | ResNet1D-SE band-limited | G→M | Overall | SPAP ≥35 mmHg | NRI, non-event component | 10,437 | — | +0.238 [+0.217, +0.261] |
| Increment | ResNet1D-SE band-limited | G→M | Overall | SPAP ≥40 mmHg | ΔAUROC | 10,437 | 18.2% | +0.055 [+0.049, +0.061] |
| Increment | ResNet1D-SE band-limited | G→M | Overall | SPAP ≥40 mmHg | Continuous NRI | 10,437 | — | +0.649 [+0.603, +0.696] |
| Increment | ResNet1D-SE band-limited | G→M | Overall | SPAP ≥40 mmHg | IDI | 10,437 | — | +0.132 [+0.121, +0.143] |
| Increment | ResNet1D-SE band-limited | G→M | Overall | SPAP ≥40 mmHg | NRI, event component | 10,437 | — | +0.315 [+0.271, +0.358] |
| Increment | ResNet1D-SE band-limited | G→M | Overall | SPAP ≥40 mmHg | NRI, non-event component | 10,437 | — | +0.334 [+0.314, +0.354] |
| Increment | ResNet1D-SE band-limited | G→M | Overall | TR Vmax >2.8 m/s | ΔAUROC | 10,437 | 16.9% | +0.052 [+0.045, +0.058] |
| Increment | ResNet1D-SE band-limited | G→M | Overall | TR Vmax >2.8 m/s | Continuous NRI | 10,437 | — | +0.628 [+0.578, +0.674] |
| Increment | ResNet1D-SE band-limited | G→M | Overall | TR Vmax >2.8 m/s | IDI | 10,437 | — | +0.118 [+0.108, +0.128] |
| Increment | ResNet1D-SE band-limited | G→M | Overall | TR Vmax >2.8 m/s | NRI, event component | 10,437 | — | +0.323 [+0.279, +0.365] |
| Increment | ResNet1D-SE band-limited | G→M | Overall | TR Vmax >2.8 m/s | NRI, non-event component | 10,437 | — | +0.305 [+0.284, +0.325] |
| Increment | ResNet1D-SE band-limited | G→M | Overall | Enlarged LAD | ΔAUROC | 10,437 | 31.6% | +0.052 [+0.046, +0.058] |
| Increment | ResNet1D-SE band-limited | G→M | Overall | Enlarged LAD | Continuous NRI | 10,437 | — | +0.554 [+0.517, +0.594] |
| Increment | ResNet1D-SE band-limited | G→M | Overall | Enlarged LAD | IDI | 10,437 | — | +0.094 [+0.088, +0.100] |
| Increment | ResNet1D-SE band-limited | G→M | Overall | Enlarged LAD | NRI, event component | 10,437 | — | +0.335 [+0.303, +0.366] |
| Increment | ResNet1D-SE band-limited | G→M | Overall | Enlarged LAD | NRI, non-event component | 10,437 | — | +0.220 [+0.198, +0.242] |
| Increment | ResNet1D-SE band-limited | G→M | Overall | Mitral E/A ≥2 | ΔAUROC | 10,437 | 8.7% | +0.038 [+0.029, +0.047] |
| Increment | ResNet1D-SE band-limited | G→M | Overall | Mitral E/A ≥2 | Continuous NRI | 10,437 | — | +0.569 [+0.506, +0.635] |
| Increment | ResNet1D-SE band-limited | G→M | Overall | Mitral E/A ≥2 | IDI | 10,437 | — | +0.073 [+0.064, +0.082] |
| Increment | ResNet1D-SE band-limited | G→M | Overall | Mitral E/A ≥2 | NRI, event component | 10,437 | — | +0.305 [+0.245, +0.368] |
| Increment | ResNet1D-SE band-limited | G→M | Overall | Mitral E/A ≥2 | NRI, non-event component | 10,437 | — | +0.263 [+0.244, +0.282] |
| Increment | ResNet1D-SE band-limited | G→M | Overall | Backward congestion composite | ΔAUROC | 10,437 | 21.5% | +0.052 [+0.047, +0.058] |
| Increment | ResNet1D-SE band-limited | G→M | Overall | Backward congestion composite | Continuous NRI | 10,437 | — | +0.590 [+0.546, +0.636] |
| Increment | ResNet1D-SE band-limited | G→M | Overall | Backward congestion composite | IDI | 10,437 | — | +0.139 [+0.129, +0.149] |
| Increment | ResNet1D-SE band-limited | G→M | Overall | Backward congestion composite | NRI, event component | 10,437 | — | +0.313 [+0.273, +0.354] |
| Increment | ResNet1D-SE band-limited | G→M | Overall | Backward congestion composite | NRI, non-event component | 10,437 | — | +0.277 [+0.257, +0.298] |
| Increment | ResNet1D-SE band-limited | G→M | Overall | NYHA class III–IV | ΔAUROC | 10,437 | 53.4% | +0.011 [+0.007, +0.015] |
| Increment | ResNet1D-SE band-limited | G→M | Preserved EF | SPAP ≥35 mmHg | ΔAUROC | 7,881 | 17.8% | +0.060 [+0.052, +0.068] |
| Increment | ResNet1D-SE band-limited | G→M | Preserved EF | SPAP ≥35 mmHg | Continuous NRI | 7,881 | — | +0.571 [+0.517, +0.625] |
| Increment | ResNet1D-SE band-limited | G→M | Preserved EF | SPAP ≥35 mmHg | IDI | 7,881 | — | +0.128 [+0.116, +0.141] |
| Increment | ResNet1D-SE band-limited | G→M | Preserved EF | SPAP ≥35 mmHg | NRI, event component | 7,881 | — | +0.230 [+0.181, +0.278] |
| Increment | ResNet1D-SE band-limited | G→M | Preserved EF | SPAP ≥35 mmHg | NRI, non-event component | 7,881 | — | +0.341 [+0.319, +0.364] |
| Increment | ResNet1D-SE band-limited | G→M | Preserved EF | SPAP ≥40 mmHg | ΔAUROC | 7,881 | 12.8% | +0.069 [+0.059, +0.079] |
| Increment | ResNet1D-SE band-limited | G→M | Preserved EF | SPAP ≥40 mmHg | Continuous NRI | 7,881 | — | +0.653 [+0.592, +0.717] |
| Increment | ResNet1D-SE band-limited | G→M | Preserved EF | SPAP ≥40 mmHg | IDI | 7,881 | — | +0.159 [+0.142, +0.177] |
| Increment | ResNet1D-SE band-limited | G→M | Preserved EF | SPAP ≥40 mmHg | NRI, event component | 7,881 | — | +0.245 [+0.189, +0.305] |
| Increment | ResNet1D-SE band-limited | G→M | Preserved EF | SPAP ≥40 mmHg | NRI, non-event component | 7,881 | — | +0.409 [+0.386, +0.429] |
| Increment | ResNet1D-SE band-limited | G→M | Preserved EF | TR Vmax >2.8 m/s | ΔAUROC | 7,881 | 12.1% | +0.066 [+0.056, +0.076] |
| Increment | ResNet1D-SE band-limited | G→M | Preserved EF | TR Vmax >2.8 m/s | Continuous NRI | 7,881 | — | +0.662 [+0.598, +0.730] |
| Increment | ResNet1D-SE band-limited | G→M | Preserved EF | TR Vmax >2.8 m/s | IDI | 7,881 | — | +0.150 [+0.132, +0.168] |
| Increment | ResNet1D-SE band-limited | G→M | Preserved EF | TR Vmax >2.8 m/s | NRI, event component | 7,881 | — | +0.261 [+0.198, +0.323] |
| Increment | ResNet1D-SE band-limited | G→M | Preserved EF | TR Vmax >2.8 m/s | NRI, non-event component | 7,881 | — | +0.401 [+0.379, +0.422] |
| Increment | ResNet1D-SE band-limited | G→M | Preserved EF | Enlarged LAD | ΔAUROC | 7,881 | 22.2% | +0.045 [+0.037, +0.053] |
| Increment | ResNet1D-SE band-limited | G→M | Preserved EF | Enlarged LAD | Continuous NRI | 7,881 | — | +0.405 [+0.356, +0.460] |
| Increment | ResNet1D-SE band-limited | G→M | Preserved EF | Enlarged LAD | IDI | 7,881 | — | +0.058 [+0.051, +0.065] |
| Increment | ResNet1D-SE band-limited | G→M | Preserved EF | Enlarged LAD | NRI, event component | 7,881 | — | +0.213 [+0.169, +0.263] |
| Increment | ResNet1D-SE band-limited | G→M | Preserved EF | Enlarged LAD | NRI, non-event component | 7,881 | — | +0.192 [+0.168, +0.217] |
| Increment | ResNet1D-SE band-limited | G→M | Preserved EF | Mitral E/A ≥2 | ΔAUROC | 7,881 | 3.6% | +0.013 [−0.002, +0.028] |
| Increment | ResNet1D-SE band-limited | G→M | Preserved EF | Mitral E/A ≥2 | Continuous NRI | 7,881 | — | +0.270 [+0.150, +0.383] |
| Increment | ResNet1D-SE band-limited | G→M | Preserved EF | Mitral E/A ≥2 | IDI | 7,881 | — | +0.016 [+0.010, +0.023] |
| Increment | ResNet1D-SE band-limited | G→M | Preserved EF | Mitral E/A ≥2 | NRI, event component | 7,881 | — | +0.079 [−0.038, +0.190] |

| Analysis | Configuration | Direction | Cohort | Label or class | Measure | Target n | Prevalence | Estimate [95% CI] or P |
| --- | --- | --- | --- | --- | --- | --- | --- | --- |
| Increment | ResNet1D-SE band-limited | G→M | Preserved EF | Mitral E/A ≥2 | NRI, non-event component | 7,881 | — | +0.191 [+0.169, +0.212] |
| Increment | ResNet1D-SE band-limited | G→M | Preserved EF | Backward congestion composite | ΔAUROC | 7,881 | 14.5% | +0.055 [+0.047, +0.063] |
| Increment | ResNet1D-SE band-limited | G→M | Preserved EF | Backward congestion composite | Continuous NRI | 7,881 | — | +0.573 [+0.510, +0.635] |
| Increment | ResNet1D-SE band-limited | G→M | Preserved EF | Backward congestion composite | IDI | 7,881 | — | +0.144 [+0.128, +0.160] |
| Increment | ResNet1D-SE band-limited | G→M | Preserved EF | Backward congestion composite | NRI, event component | 7,881 | — | +0.226 [+0.169, +0.283] |
| Increment | ResNet1D-SE band-limited | G→M | Preserved EF | Backward congestion composite | NRI, non-event component | 7,881 | — | +0.346 [+0.323, +0.369] |
| Increment | ResNet1D-SE band-limited | M→G | Overall | SPAP ≥35 mmHg | ΔAUROC | 10,491 | 14.2% | +0.035 [+0.029, +0.040] |
| Increment | ResNet1D-SE band-limited | M→G | Overall | SPAP ≥35 mmHg | Continuous NRI | 10,491 | — | +0.540 [+0.488, +0.590] |
| Increment | ResNet1D-SE band-limited | M→G | Overall | SPAP ≥35 mmHg | IDI | 10,491 | — | +0.077 [+0.067, +0.086] |
| Increment | ResNet1D-SE band-limited | M→G | Overall | SPAP ≥35 mmHg | NRI, event component | 10,491 | — | −0.061 [−0.112, −0.011] |
| Increment | ResNet1D-SE band-limited | M→G | Overall | SPAP ≥35 mmHg | NRI, non-event component | 10,491 | — | +0.601 [+0.584, +0.618] |
| Increment | ResNet1D-SE band-limited | M→G | Overall | SPAP ≥40 mmHg | ΔAUROC | 10,491 | 9.6% | +0.038 [+0.032, +0.045] |
| Increment | ResNet1D-SE band-limited | M→G | Overall | SPAP ≥40 mmHg | Continuous NRI | 10,491 | — | +0.699 [+0.632, +0.765] |
| Increment | ResNet1D-SE band-limited | M→G | Overall | SPAP ≥40 mmHg | IDI | 10,491 | — | +0.099 [+0.085, +0.113] |
| Increment | ResNet1D-SE band-limited | M→G | Overall | SPAP ≥40 mmHg | NRI, event component | 10,491 | — | +0.021 [−0.044, +0.085] |
| Increment | ResNet1D-SE band-limited | M→G | Overall | SPAP ≥40 mmHg | NRI, non-event component | 10,491 | — | +0.678 [+0.664, +0.693] |
| Increment | ResNet1D-SE band-limited | M→G | Overall | TR Vmax >2.8 m/s | ΔAUROC | 10,491 | 9.1% | +0.034 [+0.028, +0.041] |
| Increment | ResNet1D-SE band-limited | M→G | Overall | TR Vmax >2.8 m/s | Continuous NRI | 10,491 | — | +0.661 [+0.596, +0.729] |
| Increment | ResNet1D-SE band-limited | M→G | Overall | TR Vmax >2.8 m/s | IDI | 10,491 | — | +0.085 [+0.072, +0.099] |
| Increment | ResNet1D-SE band-limited | M→G | Overall | TR Vmax >2.8 m/s | NRI, event component | 10,491 | — | −0.014 [−0.078, +0.051] |
| Increment | ResNet1D-SE band-limited | M→G | Overall | TR Vmax >2.8 m/s | NRI, non-event component | 10,491 | — | +0.675 [+0.660, +0.689] |
| Increment | ResNet1D-SE band-limited | M→G | Overall | Enlarged LAD | ΔAUROC | 10,491 | 23.3% | +0.042 [+0.036, +0.048] |
| Increment | ResNet1D-SE band-limited | M→G | Overall | Enlarged LAD | Continuous NRI | 10,491 | — | +0.557 [+0.513, +0.602] |
| Increment | ResNet1D-SE band-limited | M→G | Overall | Enlarged LAD | IDI | 10,491 | — | +0.071 [+0.065, +0.078] |
| Increment | ResNet1D-SE band-limited | M→G | Overall | Enlarged LAD | NRI, event component | 10,491 | — | +0.073 [+0.035, +0.113] |
| Increment | ResNet1D-SE band-limited | M→G | Overall | Enlarged LAD | NRI, non-event component | 10,491 | — | +0.483 [+0.464, +0.502] |
| Increment | ResNet1D-SE band-limited | M→G | Overall | Mitral E/A ≥2 | ΔAUROC | 10,490 | 4.6% | +0.031 [+0.022, +0.041] |
| Increment | ResNet1D-SE band-limited | M→G | Overall | Mitral E/A ≥2 | Continuous NRI | 10,490 | — | +0.728 [+0.640, +0.818] |
| Increment | ResNet1D-SE band-limited | M→G | Overall | Mitral E/A ≥2 | IDI | 10,490 | — | +0.062 [+0.052, +0.072] |
| Increment | ResNet1D-SE band-limited | M→G | Overall | Mitral E/A ≥2 | NRI, event component | 10,490 | — | +0.172 [+0.083, +0.259] |
| Increment | ResNet1D-SE band-limited | M→G | Overall | Mitral E/A ≥2 | NRI, non-event component | 10,490 | — | +0.557 [+0.541, +0.573] |
| Increment | ResNet1D-SE band-limited | M→G | Overall | Backward congestion composite | ΔAUROC | 10,491 | 10.1% | +0.032 [+0.026, +0.038] |
| Increment | ResNet1D-SE band-limited | M→G | Overall | Backward congestion composite | Continuous NRI | 10,491 | — | +0.699 [+0.634, +0.762] |
| Increment | ResNet1D-SE band-limited | M→G | Overall | Backward congestion composite | IDI | 10,491 | — | +0.093 [+0.080, +0.105] |
| Increment | ResNet1D-SE band-limited | M→G | Overall | Backward congestion composite | NRI, event component | 10,491 | — | +0.050 [−0.012, +0.110] |
| Increment | ResNet1D-SE band-limited | M→G | Overall | Backward congestion composite | NRI, non-event component | 10,491 | — | +0.649 [+0.634, +0.664] |
| Increment | ResNet1D-SE band-limited | M→G | Overall | NYHA class III–IV | ΔAUROC | 10,491 | 37.9% | +0.016 [+0.012, +0.020] |
| Increment | ResNet1D-SE band-limited | M→G | Preserved EF | SPAP ≥35 mmHg | ΔAUROC | 8,691 | 10.3% | +0.045 [+0.036, +0.053] |
| Increment | ResNet1D-SE band-limited | M→G | Preserved EF | SPAP ≥35 mmHg | Continuous NRI | 8,691 | — | +0.542 [+0.476, +0.610] |
| Increment | ResNet1D-SE band-limited | M→G | Preserved EF | SPAP ≥35 mmHg | IDI | 8,691 | — | +0.077 [+0.065, +0.092] |
| Increment | ResNet1D-SE band-limited | M→G | Preserved EF | SPAP ≥35 mmHg | NRI, event component | 8,691 | — | −0.136 [−0.200, −0.071] |
| Increment | ResNet1D-SE band-limited | M→G | Preserved EF | SPAP ≥35 mmHg | NRI, non-event component | 8,691 | — | +0.677 [+0.662, +0.694] |
| Increment | ResNet1D-SE band-limited | M→G | Preserved EF | SPAP ≥40 mmHg | ΔAUROC | 8,691 | 6.4% | +0.055 [+0.044, +0.067] |
| Increment | ResNet1D-SE band-limited | M→G | Preserved EF | SPAP ≥40 mmHg | Continuous NRI | 8,691 | — | +0.709 [+0.624, +0.797] |
| Increment | ResNet1D-SE band-limited | M→G | Preserved EF | SPAP ≥40 mmHg | IDI | 8,691 | — | +0.116 [+0.095, +0.137] |
| Increment | ResNet1D-SE band-limited | M→G | Preserved EF | SPAP ≥40 mmHg | NRI, event component | 8,691 | — | −0.014 [−0.098, +0.073] |
| Increment | ResNet1D-SE band-limited | M→G | Preserved EF | SPAP ≥40 mmHg | NRI, non-event component | 8,691 | — | +0.724 [+0.708, +0.739] |
| Increment | ResNet1D-SE band-limited | M→G | Preserved EF | TR Vmax >2.8 m/s | ΔAUROC | 8,691 | 6.2% | +0.050 [+0.038, +0.061] |
| Increment | ResNet1D-SE band-limited | M→G | Preserved EF | TR Vmax >2.8 m/s | Continuous NRI | 8,691 | — | +0.643 [+0.560, +0.729] |
| Increment | ResNet1D-SE band-limited | M→G | Preserved EF | TR Vmax >2.8 m/s | IDI | 8,691 | — | +0.101 [+0.081, +0.123] |
| Increment | ResNet1D-SE band-limited | M→G | Preserved EF | TR Vmax >2.8 m/s | NRI, event component | 8,691 | — | −0.063 [−0.143, +0.022] |
| Increment | ResNet1D-SE band-limited | M→G | Preserved EF | TR Vmax >2.8 m/s | NRI, non-event component | 8,691 | — | +0.705 [+0.690, +0.720] |
| Increment | ResNet1D-SE band-limited | M→G | Preserved EF | Enlarged LAD | ΔAUROC | 8,691 | 16.7% | +0.040 [+0.033, +0.048] |

| Analysis | Configuration | Direction | Cohort | Label or class | Measure | Target n | Prevalence | Estimate [95% CI] or P |
|---|---|---|---|---|---|---|---|---|
| Increment | ResNet1D-SE band-limited | M→G | Preserved EF | Enlarged LAD | Continuous NRI | 8,691 | — | +0.494 [+0.439, +0.551] |
| Increment | ResNet1D-SE band-limited | M→G | Preserved EF | Enlarged LAD | IDI | 8,691 | — | +0.045 [+0.039, +0.051] |
| Increment | ResNet1D-SE band-limited | M→G | Preserved EF | Enlarged LAD | NRI, event component | 8,691 | — | +0.066 [+0.014, +0.118] |
| Increment | ResNet1D-SE band-limited | M→G | Preserved EF | Enlarged LAD | NRI, non-event component | 8,691 | — | +0.427 [+0.407, +0.447] |
| Increment | ResNet1D-SE band-limited | M→G | Preserved EF | Mitral E/A ≥2 | ΔAUROC | 8,690 | 1.8% | +0.033 [+0.015, +0.050] |
| Increment | ResNet1D-SE band-limited | M→G | Preserved EF | Mitral E/A ≥2 | Continuous NRI | 8,690 | — | +0.571 [+0.412, +0.717] |
| Increment | ResNet1D-SE band-limited | M→G | Preserved EF | Mitral E/A ≥2 | IDI | 8,690 | — | +0.011 [+0.006, +0.017] |
| Increment | ResNet1D-SE band-limited | M→G | Preserved EF | Mitral E/A ≥2 | NRI, event component | 8,690 | — | +0.115 [−0.045, +0.259] |
| Increment | ResNet1D-SE band-limited | M→G | Preserved EF | Mitral E/A ≥2 | NRI, non-event component | 8,690 | — | +0.455 [+0.437, +0.474] |
| Increment | ResNet1D-SE band-limited | M→G | Preserved EF | Backward congestion composite | ΔAUROC | 8,691 | 6.2% | +0.045 [+0.035, +0.055] |
| Increment | ResNet1D-SE band-limited | M→G | Preserved EF | Backward congestion composite | Continuous NRI | 8,691 | — | +0.636 [+0.550, +0.725] |
| Increment | ResNet1D-SE band-limited | M→G | Preserved EF | Backward congestion composite | IDI | 8,691 | — | +0.086 [+0.069, +0.104] |
| Increment | ResNet1D-SE band-limited | M→G | Preserved EF | Backward congestion composite | NRI, event component | 8,691 | — | −0.050 [−0.135, +0.039] |
| Increment | ResNet1D-SE band-limited | M→G | Preserved EF | Backward congestion composite | NRI, non-event component | 8,691 | — | +0.686 [+0.670, +0.702] |
| NYHA trend | ResNet1D-SE band-limited | G→M | Overall | JT asymptotic P | DL | 10,437 | — | <0.0001 |
| NYHA trend | ResNet1D-SE band-limited | G→M | Overall | NYHA I | DL | 357 | — | 2.391 [2.333, 2.449] |
| NYHA trend | ResNet1D-SE band-limited | G→M | Overall | NYHA II | DL | 4,510 | — | 2.439 [2.423, 2.455] |
| NYHA trend | ResNet1D-SE band-limited | G→M | Overall | NYHA III | DL | 4,097 | — | 2.829 [2.810, 2.849] |
| NYHA trend | ResNet1D-SE band-limited | G→M | Overall | NYHA IV | DL | 1,473 | — | 3.203 [3.172, 3.234] |
| NYHA trend | ResNet1D-SE band-limited | G→M | Overall | JT asymptotic P | Standard ECG | 10,437 | — | <0.0001 |
| NYHA trend | ResNet1D-SE band-limited | G→M | Overall | NYHA I | Standard ECG | 357 | — | 2.400 [2.362, 2.438] |
| NYHA trend | ResNet1D-SE band-limited | G→M | Overall | NYHA II | Standard ECG | 4,510 | — | 2.484 [2.473, 2.495] |
| NYHA trend | ResNet1D-SE band-limited | G→M | Overall | NYHA III | Standard ECG | 4,097 | — | 2.672 [2.659, 2.685] |
| NYHA trend | ResNet1D-SE band-limited | G→M | Overall | NYHA IV | Standard ECG | 1,473 | — | 2.854 [2.831, 2.877] |
| NYHA trend | ResNet1D-SE band-limited | G→M | Preserved EF | JT asymptotic P | DL | 7,881 | — | <0.0001 |
| NYHA trend | ResNet1D-SE band-limited | G→M | Preserved EF | NYHA I | DL | 317 | — | 2.309 [2.264, 2.357] |
| NYHA trend | ResNet1D-SE band-limited | G→M | Preserved EF | NYHA II | DL | 3,948 | — | 2.349 [2.335, 2.362] |
| NYHA trend | ResNet1D-SE band-limited | G→M | Preserved EF | NYHA III | DL | 2,840 | — | 2.591 [2.572, 2.611] |
| NYHA trend | ResNet1D-SE band-limited | G→M | Preserved EF | NYHA IV | DL | 776 | — | 2.884 [2.847, 2.923] |
| NYHA trend | ResNet1D-SE band-limited | G→M | Preserved EF | JT asymptotic P | Standard ECG | 7,881 | — | <0.0001 |
| NYHA trend | ResNet1D-SE band-limited | G→M | Preserved EF | NYHA I | Standard ECG | 317 | — | 2.252 [2.220, 2.282] |
| NYHA trend | ResNet1D-SE band-limited | G→M | Preserved EF | NYHA II | Standard ECG | 3,948 | — | 2.333 [2.323, 2.342] |
| NYHA trend | ResNet1D-SE band-limited | G→M | Preserved EF | NYHA III | Standard ECG | 2,840 | — | 2.437 [2.425, 2.449] |
| NYHA trend | ResNet1D-SE band-limited | G→M | Preserved EF | NYHA IV | Standard ECG | 776 | — | 2.540 [2.517, 2.563] |
| NYHA trend | ResNet1D-SE band-limited | M→G | Overall | JT asymptotic P | DL | 10,491 | — | <0.0001 |
| NYHA trend | ResNet1D-SE band-limited | M→G | Overall | NYHA I | DL | 675 | — | 2.251 [2.220, 2.282] |
| NYHA trend | ResNet1D-SE band-limited | M→G | Overall | NYHA II | DL | 5,836 | — | 2.352 [2.341, 2.364] |
| NYHA trend | ResNet1D-SE band-limited | M→G | Overall | NYHA III | DL | 3,257 | — | 2.762 [2.741, 2.781] |
| NYHA trend | ResNet1D-SE band-limited | M→G | Overall | NYHA IV | DL | 723 | — | 3.175 [3.134, 3.214] |
| NYHA trend | ResNet1D-SE band-limited | M→G | Overall | JT asymptotic P | Standard ECG | 10,491 | — | <0.0001 |
| NYHA trend | ResNet1D-SE band-limited | M→G | Overall | NYHA I | Standard ECG | 675 | — | 2.574 [2.551, 2.597] |
| NYHA trend | ResNet1D-SE band-limited | M→G | Overall | NYHA II | Standard ECG | 5,836 | — | 2.617 [2.609, 2.626] |
| NYHA trend | ResNet1D-SE band-limited | M→G | Overall | NYHA III | Standard ECG | 3,257 | — | 2.808 [2.795, 2.821] |
| NYHA trend | ResNet1D-SE band-limited | M→G | Overall | NYHA IV | Standard ECG | 723 | — | 3.019 [2.992, 3.048] |
| NYHA trend | ResNet1D-SE band-limited | M→G | Preserved EF | JT asymptotic P | DL | 8,691 | — | <0.0001 |
| NYHA trend | ResNet1D-SE band-limited | M→G | Preserved EF | NYHA I | DL | 650 | — | 2.211 [2.182, 2.240] |
| NYHA trend | ResNet1D-SE band-limited | M→G | Preserved EF | NYHA II | DL | 5,344 | — | 2.276 [2.266, 2.286] |
| NYHA trend | ResNet1D-SE band-limited | M→G | Preserved EF | NYHA III | DL | 2,332 | — | 2.536 [2.517, 2.556] |
| NYHA trend | ResNet1D-SE band-limited | M→G | Preserved EF | NYHA IV | DL | 365 | — | 2.892 [2.837, 2.944] |
| NYHA trend | ResNet1D-SE band-limited | M→G | Preserved EF | JT asymptotic P | Standard ECG | 8,691 | — | <0.0001 |
| NYHA trend | ResNet1D-SE band-limited | M→G | Preserved EF | NYHA I | Standard ECG | 650 | — | 2.444 [2.423, 2.466] |
| NYHA trend | ResNet1D-SE band-limited | M→G | Preserved EF | NYHA II | Standard ECG | 5,344 | — | 2.477 [2.470, 2.484] |
| NYHA trend | ResNet1D-SE band-limited | M→G | Preserved EF | NYHA III | Standard ECG | 2,332 | — | 2.595 [2.581, 2.607] |

| Analysis | Configuration | Direction | Cohort | Label or class | Measure | Target n | Prevalence | Estimate [95% CI] or P |
|---|---|---|---|---|---|---|---|---|
| NYHA trend | ResNet1D-SE band-limited | M→G | Preserved EF | NYHA IV | Standard ECG | 365 | — | 2.755 [2.721, 2.789] |

The backward congestion composite is positive when at least two of three components are present (SPAP of at least 35 mmHg; LAD above 38 mm in women or 40 mm in men; right atrial area above the sex-specific 90th percentile of the source cohort), negative when fewer than two can be present given the missing components, and otherwise missing. The NYHA class III–IV increment rows give the same increment analysis for that label (Fig. 5b of the main text); its prevalence is the share of NYHA class III–IV among the target patients. Assay-matched analyses keep censored NT-proBNP at the reported limits. Incremental models add the network estimates to age, sex and measured NT-proBNP with censoring indicators. ΔAUROC is the primary measure. NRI, its components and IDI are descriptive. NYHA rows show mean log NT-proBNP estimates by class and the one-sided asymptotic Jonckheere–Terpstra P. This table shows band-limited ResNet1D-SE. Supplementary Data 1 contains the expanded table with results for the four network configurations where available.

**Supplementary Table S19.** Target performance across patient subgroups.

| Subgroup level | Configuration | Direction | Cohort | n exact / total | DL $R^2$ | Standard $R^2$ | DL MAE | DL $\rho$ | DL AUROC ≥125 (n) | DL AUROC ≥300 (n) |
|---|---|---|---|---|---|---|---|---|---|---|
| Sex, Male | ResNet1D-SE band-limited | G→M | Overall | 5,924 / 6,362 | 0.551 | 0.200 | 0.439 | 0.765 | 0.889 (6,362) | 0.906 (6,362) |
| Sex, Female | ResNet1D-SE band-limited | G→M | Overall | 3,860 / 4,075 | 0.454 | 0.108 | 0.467 | 0.699 | 0.835 (4,075) | 0.854 (4,075) |
| Age, <50 years | ResNet1D-SE band-limited | G→M | Overall | 1,546 / 1,713 | 0.476 | 0.003 | 0.541 | 0.721 | 0.896 (1,713) | 0.902 (1,713) |
| Age, 50–64 years | ResNet1D-SE band-limited | G→M | Overall | 3,501 / 3,806 | 0.559 | 0.218 | 0.447 | 0.762 | 0.873 (3,806) | 0.900 (3,806) |
| Age, 65–79 years | ResNet1D-SE band-limited | G→M | Overall | 3,926 / 4,090 | 0.490 | 0.191 | 0.426 | 0.723 | 0.845 (4,090) | 0.869 (4,090) |
| Age, ≥80 years | ResNet1D-SE band-limited | G→M | Overall | 811 / 828 | 0.404 | 0.114 | 0.409 | 0.679 | 0.804 (828) | 0.851 (828) |
| Rhythm, Sinus | ResNet1D-SE band-limited | G→M | Overall | 8,295 / 8,913 | 0.523 | 0.179 | 0.450 | 0.738 | 0.862 (8,913) | 0.883 (8,913) |
| Rhythm, Irregular | ResNet1D-SE band-limited | G→M | Overall | 457 / 464 | −0.071 | −0.759 | 0.455 | 0.463 | — | 0.759 (464) |
| Rhythm, Indeterminate | ResNet1D-SE band-limited | G→M | Overall | 910 / 936 | 0.426 | −0.009 | 0.446 | 0.684 | 0.877 (936) | 0.867 (936) |
| QRS, <120 ms | ResNet1D-SE band-limited | G→M | Overall | 9,002 / 9,636 | 0.516 | 0.162 | 0.450 | 0.740 | 0.866 (9,636) | 0.884 (9,636) |
| QRS, ≥120 ms | ResNet1D-SE band-limited | G→M | Overall | 660 / 677 | 0.378 | 0.009 | 0.440 | 0.628 | 0.877 (677) | 0.845 (677) |
| LVEF, <40% | ResNet1D-SE band-limited | G→M | Overall | 1,339 / 1,396 | 0.135 | −1.117 | 0.432 | 0.481 | — | 0.825 (1,396) |
| LVEF, 40–49% | ResNet1D-SE band-limited | G→M | Overall | 1,115 / 1,160 | 0.260 | −0.618 | 0.457 | 0.584 | 0.839 (1,160) | 0.836 (1,160) |
| LVEF, ≥50% | ResNet1D-SE band-limited | G→M | Overall | 7,330 / 7,881 | 0.434 | 0.138 | 0.453 | 0.666 | 0.826 (7,881) | 0.845 (7,881) |
| NYHA, I–II | ResNet1D-SE band-limited | G→M | Overall | 4,431 / 4,867 | 0.459 | 0.152 | 0.413 | 0.661 | 0.821 (4,867) | 0.848 (4,867) |
| NYHA, III–IV | ResNet1D-SE band-limited | G→M | Overall | 5,353 / 5,570 | 0.436 | −0.021 | 0.481 | 0.702 | 0.890 (5,570) | 0.890 (5,570) |
| Sex, Male | ResNet1D-SE band-limited | G→M | Preserved EF | 4,167 / 4,540 | 0.464 | 0.114 | 0.450 | 0.685 | 0.838 (4,540) | 0.862 (4,540) |
| Sex, Female | ResNet1D-SE band-limited | G→M | Preserved EF | 3,163 / 3,341 | 0.363 | 0.011 | 0.465 | 0.617 | 0.797 (3,341) | 0.809 (3,341) |
| Age, <50 years | ResNet1D-SE band-limited | G→M | Preserved EF | 1,057 / 1,194 | 0.421 | −0.139 | 0.560 | 0.685 | 0.856 (1,194) | 0.870 (1,194) |
| Age, 50–64 years | ResNet1D-SE band-limited | G→M | Preserved EF | 2,595 / 2,864 | 0.458 | 0.130 | 0.458 | 0.653 | 0.815 (2,864) | 0.846 (2,864) |
| Age, 65–79 years | ResNet1D-SE band-limited | G→M | Preserved EF | 3,009 / 3,145 | 0.382 | 0.107 | 0.431 | 0.618 | 0.790 (3,145) | 0.815 (3,145) |
| Age, ≥80 years | ResNet1D-SE band-limited | G→M | Preserved EF | 669 / 678 | 0.312 | 0.053 | 0.402 | 0.611 | 0.770 (678) | 0.806 (678) |
| Rhythm, Sinus | ResNet1D-SE band-limited | G→M | Preserved EF | 6,391 / 6,917 | 0.426 | 0.082 | 0.454 | 0.645 | 0.815 (6,917) | 0.835 (6,917) |
| Rhythm, Irregular | ResNet1D-SE band-limited | G→M | Preserved EF | 305 / 308 | −0.156 | −0.966 | 0.472 | 0.391 | — | 0.699 (308) |
| Rhythm, Indeterminate | ResNet1D-SE band-limited | G→M | Preserved EF | 592 / 614 | 0.367 | −0.062 | 0.458 | 0.626 | 0.818 (614) | 0.816 (614) |
| QRS, <120 ms | ResNet1D-SE band-limited | G→M | Preserved EF | 7,013 / 7,558 | 0.429 | 0.081 | 0.455 | 0.660 | 0.823 (7,558) | 0.842 (7,558) |
| QRS, ≥120 ms | ResNet1D-SE band-limited | G→M | Preserved EF | 275 / 281 | 0.329 | −0.087 | 0.444 | 0.582 | 0.823 (281) | 0.775 (281) |
| LVEF, ≥50% | ResNet1D-SE band-limited | G→M | Preserved EF | 7,330 / 7,881 | 0.425 | 0.076 | 0.456 | 0.660 | 0.824 (7,881) | 0.841 (7,881) |
| NYHA, I–II | ResNet1D-SE band-limited | G→M | Preserved EF | 3,849 / 4,265 | 0.383 | 0.090 | 0.412 | 0.587 | 0.788 (4,265) | 0.813 (4,265) |
| NYHA, III–IV | ResNet1D-SE band-limited | G→M | Preserved EF | 3,481 / 3,616 | 0.363 | −0.088 | 0.505 | 0.657 | 0.840 (3,616) | 0.841 (3,616) |
| Sex, Male | ResNet1D-SE band-limited | M→G | Overall | 5,968 / 6,618 | 0.553 | 0.169 | 0.426 | 0.727 | 0.842 (6,618) | 0.882 (6,618) |
| Sex, Female | ResNet1D-SE band-limited | M→G | Overall | 3,598 / 3,873 | 0.529 | 0.148 | 0.426 | 0.700 | 0.809 (3,873) | 0.857 (3,873) |
| Age, <50 years | ResNet1D-SE band-limited | M→G | Overall | 1,344 / 1,622 | 0.556 | 0.179 | 0.499 | 0.742 | 0.870 (1,622) | 0.914 (1,622) |
| Age, 50–64 years | ResNet1D-SE band-limited | M→G | Overall | 3,866 / 4,356 | 0.529 | 0.102 | 0.440 | 0.680 | 0.811 (4,356) | 0.871 (4,356) |
| Age, 65–79 years | ResNet1D-SE band-limited | M→G | Overall | 3,839 / 3,991 | 0.532 | 0.159 | 0.389 | 0.692 | 0.799 (3,991) | 0.846 (3,991) |
| Age, ≥80 years | ResNet1D-SE band-limited | M→G | Overall | 517 / 522 | 0.370 | 0.037 | 0.411 | 0.647 | 0.787 (522) | 0.819 (522) |
| Rhythm, Sinus | ResNet1D-SE band-limited | M→G | Overall | 8,398 / 9,287 | 0.538 | 0.135 | 0.426 | 0.698 | 0.821 (9,287) | 0.867 (9,287) |
| Rhythm, Irregular | ResNet1D-SE band-limited | M→G | Overall | 320 / 321 | 0.390 | −0.024 | 0.399 | 0.648 | — | 0.802 (321) |
| Rhythm, Indeterminate | ResNet1D-SE band-limited | M→G | Overall | 776 / 809 | 0.483 | 0.207 | 0.428 | 0.711 | 0.835 (809) | 0.865 (809) |
| QRS, <120 ms | ResNet1D-SE band-limited | M→G | Overall | 8,932 / 9,838 | 0.539 | 0.147 | 0.424 | 0.705 | 0.825 (9,838) | 0.869 (9,838) |

| Subgroup level | Configuration | Direction | Cohort | n exact / total | DL $R^2$ | Standard $R^2$ | DL MAE | DL $\rho$ | DL AUROC ≥125 (n) | DL AUROC ≥300 (n) |
|---|---|---|---|---|---|---|---|---|---|---|
| QRS, ≥120 ms | ResNet1D-SE band-limited | M→G | Overall | 562 / 579 | 0.493 | 0.153 | 0.439 | 0.718 | 0.850 (579) | 0.874 (579) |
| LVEF, <40% | ResNet1D-SE band-limited | M→G | Overall | 947 / 950 | 0.296 | −0.213 | 0.424 | 0.566 | — | 0.836 (950) |
| LVEF, 40–49% | ResNet1D-SE band-limited | M→G | Overall | 829 / 850 | 0.404 | 0.051 | 0.466 | 0.644 | 0.833 (850) | 0.810 (850) |
| LVEF, ≥50% | ResNet1D-SE band-limited | M→G | Overall | 7,790 / 8,691 | 0.436 | −0.065 | 0.422 | 0.616 | 0.787 (8,691) | 0.832 (8,691) |
| NYHA, I–II | ResNet1D-SE band-limited | M→G | Overall | 5,747 / 6,511 | 0.364 | −0.241 | 0.409 | 0.576 | 0.772 (6,511) | 0.820 (6,511) |
| NYHA, III–IV | ResNet1D-SE band-limited | M→G | Overall | 3,819 / 3,980 | 0.537 | 0.211 | 0.452 | 0.751 | 0.879 (3,980) | 0.890 (3,980) |
| Sex, Male | ResNet1D-SE band-limited | M→G | Preserved EF | 4,708 / 5,344 | 0.437 | 0.062 | 0.424 | 0.616 | 0.794 (5,344) | 0.840 (5,344) |
| Sex, Female | ResNet1D-SE band-limited | M→G | Preserved EF | 3,082 / 3,347 | 0.423 | 0.055 | 0.419 | 0.607 | 0.773 (3,347) | 0.815 (3,347) |
| Age, <50 years | ResNet1D-SE band-limited | M→G | Preserved EF | 1,006 / 1,277 | 0.429 | 0.036 | 0.502 | 0.607 | 0.813 (1,277) | 0.877 (1,277) |
| Age, 50–64 years | ResNet1D-SE band-limited | M→G | Preserved EF | 3,179 / 3,655 | 0.400 | −0.032 | 0.433 | 0.551 | 0.755 (3,655) | 0.822 (3,655) |
| Age, 65–79 years | ResNet1D-SE band-limited | M→G | Preserved EF | 3,178 / 3,327 | 0.404 | 0.050 | 0.387 | 0.575 | 0.752 (3,327) | 0.796 (3,327) |
| Age, ≥80 years | ResNet1D-SE band-limited | M→G | Preserved EF | 427 / 432 | 0.263 | −0.030 | 0.407 | 0.574 | 0.751 (432) | 0.779 (432) |
| Rhythm, Sinus | ResNet1D-SE band-limited | M→G | Preserved EF | 6,972 / 7,839 | 0.419 | 0.028 | 0.421 | 0.593 | 0.778 (7,839) | 0.824 (7,839) |
| Rhythm, Irregular | ResNet1D-SE band-limited | M→G | Preserved EF | 232 / 233 | 0.323 | −0.063 | 0.414 | 0.582 | — | 0.762 (233) |
| Rhythm, Indeterminate | ResNet1D-SE band-limited | M→G | Preserved EF | 558 / 589 | 0.401 | 0.140 | 0.433 | 0.628 | 0.776 (589) | 0.823 (589) |
| QRS, <120 ms | ResNet1D-SE band-limited | M→G | Preserved EF | 7,507 / 8,392 | 0.437 | 0.067 | 0.420 | 0.614 | 0.787 (8,392) | 0.832 (8,392) |
| QRS, ≥120 ms | ResNet1D-SE band-limited | M→G | Preserved EF | 255 / 269 | 0.377 | 0.093 | 0.459 | 0.626 | 0.781 (269) | 0.812 (269) |
| LVEF, ≥50% | ResNet1D-SE band-limited | M→G | Preserved EF | 7,790 / 8,691 | 0.436 | 0.067 | 0.422 | 0.617 | 0.788 (8,691) | 0.832 (8,691) |
| NYHA, I–II | ResNet1D-SE band-limited | M→G | Preserved EF | 5,239 / 5,994 | 0.290 | −0.203 | 0.402 | 0.518 | 0.750 (5,994) | 0.791 (5,994) |
| NYHA, III–IV | ResNet1D-SE band-limited | M→G | Preserved EF | 2,551 / 2,697 | 0.469 | 0.153 | 0.462 | 0.694 | 0.831 (2,697) | 0.854 (2,697) |

$R^2$, MAE and Spearman $\rho$ use exact NT-proBNP labels. AUROC includes censored values classified by their assay limits. A dash indicates an unavailable estimate for a sparse subgroup. This table shows band-limited ResNet1D-SE. Supplementary Data 1 contains the expanded table with results for the four network configurations where available.

**Supplementary Table S20.** Occlusion, reduced leads, deployment and centred commonality.

| Analysis | Direction | Cohort | Endpoint | Condition or contrast | Target n | Estimate [95% CI] | Holm P |
|---|---|---|---|---|---|---|---|
| Test-time occlusion | G→M | Overall | LAD | P | 10,437 | +0.0338 [+0.0304, +0.0373] | ≤0.03 |
| Test-time occlusion | G→M | Overall | LAD | QRS | 10,437 | +0.2525 [+0.2364, +0.2671] | ≤0.03 |
| Test-time occlusion | G→M | Overall | LAD | ST–T | 10,437 | +0.0444 [+0.0374, +0.0515] | ≤0.03 |
| Test-time occlusion | G→M | Overall | LAD | Shifted QRS | 10,437 | +0.0003 [−0.0007, +0.0013] | 1.0000 |
| Test-time occlusion | G→M | Overall | SPAP | P | 10,437 | +0.0074 [+0.0050, +0.0099] | ≤0.03 |
| Test-time occlusion | G→M | Overall | SPAP | QRS | 10,437 | +0.4181 [+0.3913, +0.4453] | ≤0.03 |
| Test-time occlusion | G→M | Overall | SPAP | ST–T | 10,437 | +0.0392 [+0.0300, +0.0483] | ≤0.03 |
| Test-time occlusion | G→M | Overall | SPAP | Shifted QRS | 10,437 | +0.0017 [+0.0008, +0.0026] | ≤0.03 |
| Test-time occlusion | G→M | Overall | log NT-proBNP | P | 9,784 | +0.0053 [+0.0023, +0.0081] | 0.0275 |
| Test-time occlusion | G→M | Overall | log NT-proBNP | QRS | 9,784 | +0.4627 [+0.4442, +0.4805] | ≤0.03 |
| Test-time occlusion | G→M | Overall | log NT-proBNP | ST–T | 9,784 | +0.1069 [+0.0982, +0.1152] | ≤0.03 |
| Test-time occlusion | G→M | Overall | log NT-proBNP | Shifted QRS | 9,784 | +0.0070 [+0.0057, +0.0083] | ≤0.03 |
| Test-time occlusion | G→M | Overall | LVEF | P | 10,437 | +0.0063 [+0.0035, +0.0089] | ≤0.03 |
| Test-time occlusion | G→M | Overall | LVEF | QRS | 10,437 | +0.3913 [+0.3715, +0.4105] | ≤0.03 |
| Test-time occlusion | G→M | Overall | LVEF | ST–T | 10,437 | +0.0600 [+0.0532, +0.0673] | ≤0.03 |
| Test-time occlusion | G→M | Overall | LVEF | Shifted QRS | 10,437 | +0.0028 [+0.0015, +0.0040] | ≤0.03 |
| Test-time occlusion | G→M | Overall | NYHA III–IV | P | 10,437 | +0.0016 [+0.0002, +0.0029] | 0.1099 |
| Test-time occlusion | G→M | Overall | NYHA III–IV | QRS | 10,437 | +0.0686 [+0.0603, +0.0766] | ≤0.03 |
| Test-time occlusion | G→M | Overall | NYHA III–IV | ST–T | 10,437 | +0.0119 [+0.0082, +0.0156] | ≤0.03 |
| Test-time occlusion | G→M | Overall | NYHA III–IV | Shifted QRS | 10,437 | +0.0003 [−0.0002, +0.0007] | 0.6537 |
| Test-time occlusion | M→G | Overall | LAD | P | 10,491 | +0.0161 [+0.0118, +0.0206] | ≤0.03 |
| Test-time occlusion | M→G | Overall | LAD | QRS | 10,491 | +0.2746 [+0.2563, +0.2919] | ≤0.03 |
| Test-time occlusion | M→G | Overall | LAD | ST–T | 10,491 | +0.0179 [+0.0104, +0.0259] | ≤0.03 |
| Test-time occlusion | M→G | Overall | LAD | Shifted QRS | 10,491 | +0.0022 [+0.0009, +0.0035] | 0.0300 |
| Test-time occlusion | M→G | Overall | SPAP | P | 10,491 | +0.0149 [+0.0110, +0.0188] | ≤0.03 |

| Analysis | Direction | Cohort | Endpoint | Condition or contrast | Target n | Estimate [95% CI] | Holm P |
|---|---|---|---|---|---|---|---|
| Test-time occlusion | M→G | Overall | SPAP | QRS | 10,491 | +0.3458 [+0.3113, +0.3804] | ≤0.03 |
| Test-time occlusion | M→G | Overall | SPAP | ST–T | 10,491 | +0.1145 [+0.0968, +0.1337] | ≤0.03 |
| Test-time occlusion | M→G | Overall | SPAP | Shifted QRS | 10,491 | +0.0005 [−0.0012, +0.0021] | 1.0000 |
| Test-time occlusion | M→G | Overall | log NT-proBNP | P | 9,566 | +0.0300 [+0.0262, +0.0340] | ≤0.03 |
| Test-time occlusion | M→G | Overall | log NT-proBNP | QRS | 9,566 | +0.3079 [+0.2947, +0.3212] | ≤0.03 |
| Test-time occlusion | M→G | Overall | log NT-proBNP | ST–T | 9,566 | +0.0841 [+0.0766, +0.0923] | ≤0.03 |
| Test-time occlusion | M→G | Overall | log NT-proBNP | Shifted QRS | 9,566 | −0.0003 [−0.0012, +0.0007] | 1.0000 |
| Test-time occlusion | M→G | Overall | LVEF | P | 10,491 | +0.0141 [+0.0111, +0.0172] | ≤0.03 |
| Test-time occlusion | M→G | Overall | LVEF | QRS | 10,491 | +0.4134 [+0.3975, +0.4294] | ≤0.03 |
| Test-time occlusion | M→G | Overall | LVEF | ST–T | 10,491 | +0.0339 [+0.0274, +0.0402] | ≤0.03 |
| Test-time occlusion | M→G | Overall | LVEF | Shifted QRS | 10,491 | +0.0003 [−0.0011, +0.0017] | 1.0000 |
| Test-time occlusion | M→G | Overall | NYHA III–IV | P | 10,491 | +0.0040 [+0.0019, +0.0062] | ≤0.03 |
| Test-time occlusion | M→G | Overall | NYHA III–IV | QRS | 10,491 | +0.0608 [+0.0531, +0.0685] | ≤0.03 |
| Test-time occlusion | M→G | Overall | NYHA III–IV | ST–T | 10,491 | +0.0160 [+0.0119, +0.0200] | ≤0.03 |
| Test-time occlusion | M→G | Overall | NYHA III–IV | Shifted QRS | 10,491 | +0.0001 [−0.0003, +0.0006] | 1.0000 |
| Remove and retrain | G→M | Overall | LAD | P | 10,437 | +0.0130 [+0.0096, +0.0164] | ≤0.02 |
| Remove and retrain | G→M | Overall | LAD | QRS | 10,437 | +0.0306 [+0.0229, +0.0382] | ≤0.02 |
| Remove and retrain | G→M | Overall | LAD | ST–T | 10,437 | −0.0045 [−0.0097, +0.0006] | 0.2684 |
| Remove and retrain | G→M | Overall | SPAP | P | 10,437 | +0.0120 [+0.0073, +0.0162] | ≤0.02 |
| Remove and retrain | G→M | Overall | SPAP | QRS | 10,437 | +0.0490 [+0.0326, +0.0652] | ≤0.02 |
| Remove and retrain | G→M | Overall | SPAP | ST–T | 10,437 | +0.0011 [−0.0063, +0.0086] | 1.0000 |
| Remove and retrain | G→M | Overall | log NT-proBNP | P | 9,784 | +0.0062 [+0.0030, +0.0097] | 0.0125 |
| Remove and retrain | G→M | Overall | log NT-proBNP | QRS | 9,784 | +0.0420 [+0.0337, +0.0505] | ≤0.02 |
| Remove and retrain | G→M | Overall | log NT-proBNP | ST–T | 9,784 | +0.0238 [+0.0166, +0.0309] | ≤0.02 |
| Remove and retrain | G→M | Overall | LVEF | P | 10,437 | +0.0128 [+0.0090, +0.0166] | ≤0.02 |
| Remove and retrain | G→M | Overall | LVEF | QRS | 10,437 | +0.0568 [+0.0477, +0.0667] | ≤0.02 |
| Remove and retrain | G→M | Overall | LVEF | ST–T | 10,437 | +0.0174 [+0.0113, +0.0238] | ≤0.02 |
| Remove and retrain | G→M | Overall | NYHA III–IV | P | 10,437 | +0.0016 [+0.0001, +0.0030] | 0.1379 |
| Remove and retrain | G→M | Overall | NYHA III–IV | QRS | 10,437 | +0.0061 [+0.0026, +0.0094] | ≤0.02 |
| Remove and retrain | G→M | Overall | NYHA III–IV | ST–T | 10,437 | +0.0005 [−0.0020, +0.0030] | 1.0000 |
| Remove and retrain | M→G | Overall | LAD | P | 10,491 | +0.0136 [+0.0088, +0.0181] | ≤0.02 |
| Remove and retrain | M→G | Overall | LAD | QRS | 10,491 | +0.0159 [+0.0069, +0.0248] | 0.0125 |
| Remove and retrain | M→G | Overall | LAD | ST–T | 10,491 | −0.0063 [−0.0123, −0.0003] | 0.1739 |
| Remove and retrain | M→G | Overall | SPAP | P | 10,491 | +0.0147 [+0.0077, +0.0218] | ≤0.02 |
| Remove and retrain | M→G | Overall | SPAP | QRS | 10,491 | +0.0589 [+0.0407, +0.0767] | ≤0.02 |
| Remove and retrain | M→G | Overall | SPAP | ST–T | 10,491 | −0.0047 [−0.0135, +0.0038] | 0.6087 |
| Remove and retrain | M→G | Overall | log NT-proBNP | P | 9,566 | +0.0150 [+0.0114, +0.0186] | ≤0.02 |
| Remove and retrain | M→G | Overall | log NT-proBNP | QRS | 9,566 | +0.0613 [+0.0545, +0.0687] | ≤0.02 |
| Remove and retrain | M→G | Overall | log NT-proBNP | ST–T | 9,566 | +0.0320 [+0.0262, +0.0382] | ≤0.02 |
| Remove and retrain | M→G | Overall | LVEF | P | 10,491 | +0.0152 [+0.0111, +0.0191] | ≤0.02 |
| Remove and retrain | M→G | Overall | LVEF | QRS | 10,491 | +0.0748 [+0.0655, +0.0843] | ≤0.02 |
| Remove and retrain | M→G | Overall | LVEF | ST–T | 10,491 | +0.0170 [+0.0119, +0.0223] | ≤0.02 |
| Remove and retrain | M→G | Overall | NYHA III–IV | P | 10,491 | −0.0006 [−0.0024, +0.0013] | 0.6087 |
| Remove and retrain | M→G | Overall | NYHA III–IV | QRS | 10,491 | +0.0109 [+0.0074, +0.0145] | ≤0.02 |
| Remove and retrain | M→G | Overall | NYHA III–IV | ST–T | 10,491 | +0.0027 [−0.0005, +0.0058] | 0.2849 |
| Lead performance | G→M | Overall | LAD | 12 leads | 10,437 | 0.307 [0.292, 0.321] | — |
| Lead performance | G→M | Overall | LAD | Lead I | 10,437 | 0.243 [0.229, 0.257] | — |
| Lead contrast | G→M | Overall | LAD | Lead I − 12 leads | 10,437 | −0.064 [−0.075, −0.052] | — |
| Lead performance | G→M | Overall | LAD | Lead II | 10,437 | 0.224 [0.209, 0.238] | — |
| Lead contrast | G→M | Overall | LAD | Lead II − 12 leads | 10,437 | −0.083 [−0.094, −0.071] | — |
| Lead performance | G→M | Overall | LAD | 6 limb leads | 10,437 | 0.264 [0.250, 0.277] | — |
| Lead contrast | G→M | Overall | LAD | 6 limb leads − 12 leads | 10,437 | −0.043 [−0.053, −0.033] | — |
| Lead performance | G→M | Overall | SPAP | 12 leads | 10,437 | 0.385 [0.360, 0.408] | — |

| Analysis | Direction | Cohort | Endpoint | Condition or contrast | Target n | Estimate [95% CI] | Holm P |
|---|---|---|---|---|---|---|---|
| Lead performance | G→M | Overall | SPAP | Lead I | 10,437 | 0.247 [0.220, 0.274] | — |
| Lead contrast | G→M | Overall | SPAP | Lead I − 12 leads | 10,437 | −0.138 [−0.158, −0.117] | — |
| Lead performance | G→M | Overall | SPAP | Lead II | 10,437 | 0.135 [0.120, 0.150] | — |
| Lead contrast | G→M | Overall | SPAP | Lead II − 12 leads | 10,437 | −0.250 [−0.274, −0.226] | — |
| Lead performance | G→M | Overall | SPAP | 6 limb leads | 10,437 | 0.257 [0.230, 0.284] | — |
| Lead contrast | G→M | Overall | SPAP | 6 limb leads − 12 leads | 10,437 | −0.128 [−0.144, −0.111] | — |
| Lead performance | G→M | Overall | log NT-proBNP | 12 leads | 9,784 | 0.514 [0.499, 0.529] | — |
| Lead performance | G→M | Overall | log NT-proBNP | Lead I | 9,784 | 0.392 [0.375, 0.408] | — |
| Lead contrast | G→M | Overall | log NT-proBNP | Lead I − 12 leads | 9,784 | −0.123 [−0.137, −0.109] | — |
| Lead performance | G→M | Overall | log NT-proBNP | Lead II | 9,784 | 0.367 [0.351, 0.383] | — |
| Lead contrast | G→M | Overall | log NT-proBNP | Lead II − 12 leads | 9,784 | −0.147 [−0.162, −0.132] | — |
| Lead performance | G→M | Overall | log NT-proBNP | 6 limb leads | 9,784 | 0.423 [0.408, 0.438] | — |
| Lead contrast | G→M | Overall | log NT-proBNP | 6 limb leads − 12 leads | 9,784 | −0.091 [−0.104, −0.079] | — |
| Lead performance | G→M | Overall | LVEF | 12 leads | 10,437 | 0.571 [0.553, 0.588] | — |
| Lead performance | G→M | Overall | LVEF | Lead I | 10,437 | 0.480 [0.463, 0.496] | — |
| Lead contrast | G→M | Overall | LVEF | Lead I − 12 leads | 10,437 | −0.092 [−0.106, −0.077] | — |
| Lead performance | G→M | Overall | LVEF | Lead II | 10,437 | 0.436 [0.417, 0.453] | — |
| Lead contrast | G→M | Overall | LVEF | Lead II − 12 leads | 10,437 | −0.136 [−0.152, −0.120] | — |
| Lead performance | G→M | Overall | LVEF | 6 limb leads | 10,437 | 0.533 [0.518, 0.549] | — |
| Lead contrast | G→M | Overall | LVEF | 6 limb leads − 12 leads | 10,437 | −0.038 [−0.051, −0.025] | — |
| Lead performance | G→M | Overall | NYHA III–IV | 12 leads | 10,437 | 0.721 [0.712, 0.731] | — |
| Lead performance | G→M | Overall | NYHA III–IV | Lead I | 10,437 | 0.709 [0.699, 0.719] | — |
| Lead contrast | G→M | Overall | NYHA III–IV | Lead I − 12 leads | 10,437 | −0.012 [−0.018, −0.007] | — |
| Lead performance | G→M | Overall | NYHA III–IV | Lead II | 10,437 | 0.701 [0.691, 0.711] | — |
| Lead contrast | G→M | Overall | NYHA III–IV | Lead II − 12 leads | 10,437 | −0.021 [−0.027, −0.014] | — |
| Lead performance | G→M | Overall | NYHA III–IV | 6 limb leads | 10,437 | 0.713 [0.703, 0.723] | — |
| Lead contrast | G→M | Overall | NYHA III–IV | 6 limb leads − 12 leads | 10,437 | −0.009 [−0.014, −0.004] | — |
| Lead performance | M→G | Overall | LAD | 12 leads | 10,491 | 0.287 [0.268, 0.305] | — |
| Lead performance | M→G | Overall | LAD | Lead I | 10,491 | 0.247 [0.230, 0.263] | — |
| Lead contrast | M→G | Overall | LAD | Lead I − 12 leads | 10,491 | −0.040 [−0.055, −0.025] | — |
| Lead performance | M→G | Overall | LAD | Lead II | 10,491 | 0.224 [0.207, 0.242] | — |
| Lead contrast | M→G | Overall | LAD | Lead II − 12 leads | 10,491 | −0.062 [−0.077, −0.048] | — |
| Lead performance | M→G | Overall | LAD | 6 limb leads | 10,491 | 0.279 [0.261, 0.298] | — |
| Lead contrast | M→G | Overall | LAD | 6 limb leads − 12 leads | 10,491 | −0.008 [−0.020, +0.005] | — |
| Lead performance | M→G | Overall | SPAP | 12 leads | 10,491 | 0.377 [0.341, 0.411] | — |
| Lead performance | M→G | Overall | SPAP | Lead I | 10,491 | 0.197 [0.154, 0.237] | — |
| Lead contrast | M→G | Overall | SPAP | Lead I − 12 leads | 10,491 | −0.180 [−0.205, −0.156] | — |
| Lead performance | M→G | Overall | SPAP | Lead II | 10,491 | 0.091 [0.061, 0.119] | — |
| Lead contrast | M→G | Overall | SPAP | Lead II − 12 leads | 10,491 | −0.286 [−0.314, −0.258] | — |
| Lead performance | M→G | Overall | SPAP | 6 limb leads | 10,491 | 0.263 [0.225, 0.300] | — |
| Lead contrast | M→G | Overall | SPAP | 6 limb leads − 12 leads | 10,491 | −0.114 [−0.132, −0.096] | — |
| Lead performance | M→G | Overall | log NT-proBNP | 12 leads | 9,566 | 0.545 [0.532, 0.558] | — |
| Lead performance | M→G | Overall | log NT-proBNP | Lead I | 9,566 | 0.399 [0.382, 0.415] | — |
| Lead contrast | M→G | Overall | log NT-proBNP | Lead I − 12 leads | 9,566 | −0.146 [−0.158, −0.134] | — |
| Lead performance | M→G | Overall | log NT-proBNP | Lead II | 9,566 | 0.348 [0.330, 0.364] | — |
| Lead contrast | M→G | Overall | log NT-proBNP | Lead II − 12 leads | 9,566 | −0.197 [−0.211, −0.185] | — |
| Lead performance | M→G | Overall | log NT-proBNP | 6 limb leads | 9,566 | 0.440 [0.424, 0.454] | — |
| Lead contrast | M→G | Overall | log NT-proBNP | 6 limb leads − 12 leads | 9,566 | −0.105 [−0.116, −0.095] | — |
| Lead performance | M→G | Overall | LVEF | 12 leads | 10,491 | 0.576 [0.560, 0.592] | — |
| Lead performance | M→G | Overall | LVEF | Lead I | 10,491 | 0.470 [0.452, 0.488] | — |
| Lead contrast | M→G | Overall | LVEF | Lead I − 12 leads | 10,491 | −0.106 [−0.120, −0.093] | — |
| Lead performance | M→G | Overall | LVEF | Lead II | 10,491 | 0.412 [0.392, 0.430] | — |
| Lead contrast | M→G | Overall | LVEF | Lead II − 12 leads | 10,491 | −0.164 [−0.179, −0.149] | — |

| Analysis | Direction | Cohort | Endpoint | Condition or contrast | Target n | Estimate [95% CI] | Holm P |
|---|---|---|---|---|---|---|---|
| Lead performance | M→G | Overall | LVEF | 6 limb leads | 10,491 | 0.526 [0.509, 0.543] | — |
| Lead contrast | M→G | Overall | LVEF | 6 limb leads − 12 leads | 10,491 | −0.049 [−0.061, −0.038] | — |
| Lead performance | M→G | Overall | NYHA III–IV | 12 leads | 10,491 | 0.744 [0.734, 0.754] | — |
| Lead performance | M→G | Overall | NYHA III–IV | Lead I | 10,491 | 0.732 [0.722, 0.742] | — |
| Lead contrast | M→G | Overall | NYHA III–IV | Lead I − 12 leads | 10,491 | −0.012 [−0.017, −0.006] | — |
| Lead performance | M→G | Overall | NYHA III–IV | Lead II | 10,491 | 0.709 [0.699, 0.719] | — |
| Lead contrast | M→G | Overall | NYHA III–IV | Lead II − 12 leads | 10,491 | −0.035 [−0.042, −0.028] | — |
| Lead performance | M→G | Overall | NYHA III–IV | 6 limb leads | 10,491 | 0.732 [0.722, 0.742] | — |
| Lead contrast | M→G | Overall | NYHA III–IV | 6 limb leads − 12 leads | 10,491 | −0.012 [−0.017, −0.007] | — |
| Lead contrast | G→M | Overall | LAD | Lead I − Lead II | 10,437 | +0.019 [+0.007, +0.030] | — |
| Lead contrast | G→M | Overall | LAD | 6 limb leads − Lead I | 10,437 | +0.021 [+0.013, +0.029] | — |
| Lead contrast | G→M | Overall | SPAP | Lead I − Lead II | 10,437 | +0.112 [+0.086, +0.136] | — |
| Lead contrast | G→M | Overall | SPAP | 6 limb leads − Lead I | 10,437 | +0.010 [−0.004, +0.025] | — |
| Lead contrast | G→M | Overall | log NT-proBNP | Lead I − Lead II | 9,784 | +0.024 [+0.011, +0.039] | — |
| Lead contrast | G→M | Overall | log NT-proBNP | 6 limb leads − Lead I | 9,784 | +0.032 [+0.023, +0.040] | — |
| Lead contrast | G→M | Overall | LVEF | Lead I − Lead II | 10,437 | +0.044 [+0.027, +0.061] | — |
| Lead contrast | G→M | Overall | LVEF | 6 limb leads − Lead I | 10,437 | +0.054 [+0.044, +0.064] | — |
| Lead contrast | G→M | Overall | NYHA III–IV | Lead I − Lead II | 10,437 | +0.008 [+0.002, +0.015] | — |
| Lead contrast | G→M | Overall | NYHA III–IV | 6 limb leads − Lead I | 10,437 | +0.004 [+0.000, +0.007] | — |
| Lead contrast | M→G | Overall | LAD | Lead I − Lead II | 10,491 | +0.022 [+0.007, +0.038] | — |
| Lead contrast | M→G | Overall | LAD | 6 limb leads − Lead I | 10,491 | +0.032 [+0.020, +0.045] | — |
| Lead contrast | M→G | Overall | SPAP | Lead I − Lead II | 10,491 | +0.105 [+0.072, +0.137] | — |
| Lead contrast | M→G | Overall | SPAP | 6 limb leads − Lead I | 10,491 | +0.067 [+0.050, +0.084] | — |
| Lead contrast | M→G | Overall | log NT-proBNP | Lead I − Lead II | 9,566 | +0.052 [+0.038, +0.065] | — |
| Lead contrast | M→G | Overall | log NT-proBNP | 6 limb leads − Lead I | 9,566 | +0.040 [+0.033, +0.048] | — |
| Lead contrast | M→G | Overall | LVEF | Lead I − Lead II | 10,491 | +0.058 [+0.041, +0.074] | — |
| Lead contrast | M→G | Overall | LVEF | 6 limb leads − Lead I | 10,491 | +0.057 [+0.045, +0.068] | — |
| Lead contrast | M→G | Overall | NYHA III–IV | Lead I − Lead II | 10,491 | +0.023 [+0.016, +0.030] | — |
| Lead contrast | M→G | Overall | NYHA III–IV | 6 limb leads − Lead I | 10,491 | +0.000 [−0.004, +0.004] | — |
| Deployment, ResNet1D-SE band-limited | G→M | Overall | LAD | Cross-vendor | 10,437 | 0.307 [0.292, 0.322] | — |
| Deployment, ResNet1D-SE band-limited | G→M | Overall | LAD | Within-vendor OOF | 10,437 | 0.314 [0.298, 0.331] | — |
| Deployment, ResNet1D-SE band-limited | G→M | Overall | LAD | Cross − within | 10,437 | −0.007 [−0.016, +0.002] | — |
| Deployment, ResNet1D-SE band-limited | G→M | Overall | SPAP | Cross-vendor | 10,437 | 0.385 [0.361, 0.407] | — |
| Deployment, ResNet1D-SE band-limited | G→M | Overall | SPAP | Within-vendor OOF | 10,437 | 0.405 [0.379, 0.430] | — |
| Deployment, ResNet1D-SE band-limited | G→M | Overall | SPAP | Cross − within | 10,437 | −0.021 [−0.033, −0.009] | — |
| Deployment, ResNet1D-SE band-limited | G→M | Overall | log NT-proBNP | Cross-vendor | 9,784 | 0.514 [0.499, 0.528] | — |
| Deployment, ResNet1D-SE band-limited | G→M | Overall | log NT-proBNP | Within-vendor OOF | 9,784 | 0.542 [0.529, 0.554] | — |
| Deployment, ResNet1D-SE band-limited | G→M | Overall | log NT-proBNP | Cross − within | 9,784 | −0.028 [−0.036, −0.020] | — |
| Deployment, ResNet1D-SE band-limited | G→M | Overall | LVEF | Cross-vendor | 10,437 | 0.571 [0.553, 0.588] | — |
| Deployment, ResNet1D-SE band-limited | G→M | Overall | LVEF | Within-vendor OOF | 10,437 | 0.579 [0.562, 0.595] | — |
| Deployment, ResNet1D-SE band-limited | G→M | Overall | LVEF | Cross − within | 10,437 | −0.008 [−0.016, +0.000] | — |
| Deployment, ResNet1D-SE band-limited | G→M | Overall | NYHA III–IV | Cross-vendor | 10,437 | 0.721 [0.712, 0.731] | — |
| Deployment, ResNet1D-SE band-limited | G→M | Overall | NYHA III–IV | Within-vendor OOF | 10,437 | 0.724 [0.715, 0.734] | — |
| Deployment, ResNet1D-SE band-limited | G→M | Overall | NYHA III–IV | Cross − within | 10,437 | −0.003 [−0.006, +0.000] | — |
| Deployment, ResNet1D-SE band-limited | G→M | Preserved EF | LAD | Cross-vendor | 7,881 | 0.174 [0.155, 0.191] | — |
| Deployment, ResNet1D-SE band-limited | G→M | Preserved EF | LAD | Within-vendor OOF | 7,881 | 0.177 [0.159, 0.194] | — |
| Deployment, ResNet1D-SE band-limited | G→M | Preserved EF | LAD | Cross − within | 7,881 | −0.003 [−0.013, +0.007] | — |
| Deployment, ResNet1D-SE band-limited | G→M | Preserved EF | SPAP | Cross-vendor | 7,881 | 0.408 [0.373, 0.442] | — |
| Deployment, ResNet1D-SE band-limited | G→M | Preserved EF | SPAP | Within-vendor OOF | 7,881 | 0.436 [0.399, 0.471] | — |
| Deployment, ResNet1D-SE band-limited | G→M | Preserved EF | SPAP | Cross − within | 7,881 | −0.027 [−0.042, −0.011] | — |
| Deployment, ResNet1D-SE band-limited | G→M | Preserved EF | log NT-proBNP | Cross-vendor | 7,330 | 0.425 [0.407, 0.443] | — |
| Deployment, ResNet1D-SE band-limited | G→M | Preserved EF | log NT-proBNP | Within-vendor OOF | 7,330 | 0.453 [0.436, 0.469] | — |
| Deployment, ResNet1D-SE band-limited | G→M | Preserved EF | log NT-proBNP | Cross − within | 7,330 | −0.028 [−0.038, −0.018] | — |

| Analysis | Direction | Cohort | Endpoint | Condition or contrast | Target n | Estimate [95% CI] | Holm P |
|---|---|---|---|---|---|---|---|
| Deployment, ResNet1D-SE band-limited | G→M | Preserved EF | LVEF | Cross-vendor | 7,881 | 0.131 [0.114, 0.148] | — |
| Deployment, ResNet1D-SE band-limited | G→M | Preserved EF | LVEF | Within-vendor OOF | 7,881 | 0.113 [0.095, 0.130] | — |
| Deployment, ResNet1D-SE band-limited | G→M | Preserved EF | LVEF | Cross − within | 7,881 | +0.017 [+0.007, +0.028] | — |
| Deployment, ResNet1D-SE band-limited | G→M | Preserved EF | NYHA III–IV | Cross-vendor | 7,881 | 0.678 [0.666, 0.689] | — |
| Deployment, ResNet1D-SE band-limited | G→M | Preserved EF | NYHA III–IV | Within-vendor OOF | 7,881 | 0.678 [0.666, 0.689] | — |
| Deployment, ResNet1D-SE band-limited | G→M | Preserved EF | NYHA III–IV | Cross − within | 7,881 | +0.000 [−0.004, +0.005] | — |
| Deployment, ResNet1D-SE band-limited | M→G | Overall | LAD | Cross-vendor | 10,491 | 0.287 [0.267, 0.305] | — |
| Deployment, ResNet1D-SE band-limited | M→G | Overall | LAD | Within-vendor OOF | 10,491 | 0.293 [0.275, 0.310] | — |
| Deployment, ResNet1D-SE band-limited | M→G | Overall | LAD | Cross − within | 10,491 | −0.006 [−0.014, +0.002] | — |
| Deployment, ResNet1D-SE band-limited | M→G | Overall | SPAP | Cross-vendor | 10,491 | 0.377 [0.341, 0.412] | — |
| Deployment, ResNet1D-SE band-limited | M→G | Overall | SPAP | Within-vendor OOF | 10,491 | 0.351 [0.316, 0.383] | — |
| Deployment, ResNet1D-SE band-limited | M→G | Overall | SPAP | Cross − within | 10,491 | +0.026 [+0.011, +0.041] | — |
| Deployment, ResNet1D-SE band-limited | M→G | Overall | log NT-proBNP | Cross-vendor | 9,566 | 0.545 [0.532, 0.559] | — |
| Deployment, ResNet1D-SE band-limited | M→G | Overall | log NT-proBNP | Within-vendor OOF | 9,566 | 0.546 [0.532, 0.561] | — |
| Deployment, ResNet1D-SE band-limited | M→G | Overall | log NT-proBNP | Cross − within | 9,566 | −0.001 [−0.008, +0.006] | — |
| Deployment, ResNet1D-SE band-limited | M→G | Overall | LVEF | Cross-vendor | 10,491 | 0.576 [0.559, 0.591] | — |
| Deployment, ResNet1D-SE band-limited | M→G | Overall | LVEF | Within-vendor OOF | 10,491 | 0.566 [0.548, 0.585] | — |
| Deployment, ResNet1D-SE band-limited | M→G | Overall | LVEF | Cross − within | 10,491 | +0.009 [+0.002, +0.016] | — |
| Deployment, ResNet1D-SE band-limited | M→G | Overall | NYHA III–IV | Cross-vendor | 10,491 | 0.744 [0.734, 0.754] | — |
| Deployment, ResNet1D-SE band-limited | M→G | Overall | NYHA III–IV | Within-vendor OOF | 10,491 | 0.742 [0.732, 0.752] | — |
| Deployment, ResNet1D-SE band-limited | M→G | Overall | NYHA III–IV | Cross − within | 10,491 | +0.003 [−0.001, +0.006] | — |
| Deployment, ResNet1D-SE band-limited | M→G | Preserved EF | LAD | Cross-vendor | 8,691 | 0.181 [0.165, 0.198] | — |
| Deployment, ResNet1D-SE band-limited | M→G | Preserved EF | LAD | Within-vendor OOF | 8,691 | 0.190 [0.172, 0.206] | — |
| Deployment, ResNet1D-SE band-limited | M→G | Preserved EF | LAD | Cross − within | 8,691 | −0.008 [−0.019, +0.003] | — |
| Deployment, ResNet1D-SE band-limited | M→G | Preserved EF | SPAP | Cross-vendor | 8,691 | 0.351 [0.296, 0.402] | — |
| Deployment, ResNet1D-SE band-limited | M→G | Preserved EF | SPAP | Within-vendor OOF | 8,691 | 0.346 [0.293, 0.393] | — |
| Deployment, ResNet1D-SE band-limited | M→G | Preserved EF | SPAP | Cross − within | 8,691 | +0.005 [−0.015, +0.024] | — |
| Deployment, ResNet1D-SE band-limited | M→G | Preserved EF | log NT-proBNP | Cross-vendor | 7,790 | 0.436 [0.419, 0.453] | — |
| Deployment, ResNet1D-SE band-limited | M→G | Preserved EF | log NT-proBNP | Within-vendor OOF | 7,790 | 0.445 [0.428, 0.461] | — |
| Deployment, ResNet1D-SE band-limited | M→G | Preserved EF | log NT-proBNP | Cross − within | 7,790 | −0.009 [−0.019, +0.001] | — |
| Deployment, ResNet1D-SE band-limited | M→G | Preserved EF | LVEF | Cross-vendor | 8,691 | 0.125 [0.111, 0.139] | — |
| Deployment, ResNet1D-SE band-limited | M→G | Preserved EF | LVEF | Within-vendor OOF | 8,691 | 0.119 [0.103, 0.135] | — |
| Deployment, ResNet1D-SE band-limited | M→G | Preserved EF | LVEF | Cross − within | 8,691 | +0.005 [−0.004, +0.015] | — |
| Deployment, ResNet1D-SE band-limited | M→G | Preserved EF | NYHA III–IV | Cross-vendor | 8,691 | 0.691 [0.679, 0.703] | — |
| Deployment, ResNet1D-SE band-limited | M→G | Preserved EF | NYHA III–IV | Within-vendor OOF | 8,691 | 0.688 [0.676, 0.699] | — |
| Deployment, ResNet1D-SE band-limited | M→G | Preserved EF | NYHA III–IV | Cross − within | 8,691 | +0.004 [−0.001, +0.008] | — |
| Deployment, ResNet1D-SE band-limited | G→M | Overall | LAD | Cross-vendor, 3 networks | 10,437 | 0.291 [0.276, 0.307] | — |
| Deployment, ResNet1D-SE band-limited | G→M | Overall | LAD | Cross − within, 3 networks per ensemble | 10,437 | −0.023 [−0.032, −0.014] | — |
| Deployment, ResNet1D-SE band-limited | G→M | Overall | SPAP | Cross-vendor, 3 networks | 10,437 | 0.369 [0.344, 0.392] | — |
| Deployment, ResNet1D-SE band-limited | G→M | Overall | SPAP | Cross − within, 3 networks per ensemble | 10,437 | −0.036 [−0.050, −0.023] | — |
| Deployment, ResNet1D-SE band-limited | G→M | Overall | log NT-proBNP | Cross-vendor, 3 networks | 9,784 | 0.499 [0.483, 0.514] | — |
| Deployment, ResNet1D-SE band-limited | G→M | Overall | log NT-proBNP | Cross − within, 3 networks per ensemble | 9,784 | −0.043 [−0.051, −0.034] | — |
| Deployment, ResNet1D-SE band-limited | G→M | Overall | LVEF | Cross-vendor, 3 networks | 10,437 | 0.562 [0.544, 0.579] | — |
| Deployment, ResNet1D-SE band-limited | G→M | Overall | LVEF | Cross − within, 3 networks per ensemble | 10,437 | −0.017 [−0.025, −0.009] | — |
| Deployment, ResNet1D-SE band-limited | G→M | Overall | NYHA III–IV | Cross-vendor, 3 networks | 10,437 | 0.718 [0.708, 0.727] | — |
| Deployment, ResNet1D-SE band-limited | G→M | Overall | NYHA III–IV | Cross − within, 3 networks per ensemble | 10,437 | −0.007 [−0.010, −0.003] | — |
| Deployment, ResNet1D-SE band-limited | M→G | Overall | LAD | Cross-vendor, 3 networks | 10,491 | 0.282 [0.262, 0.302] | — |
| Deployment, ResNet1D-SE band-limited | M→G | Overall | LAD | Cross − within, 3 networks per ensemble | 10,491 | −0.010 [−0.020, −0.001] | — |
| Deployment, ResNet1D-SE band-limited | M→G | Overall | SPAP | Cross-vendor, 3 networks | 10,491 | 0.364 [0.328, 0.398] | — |
| Deployment, ResNet1D-SE band-limited | M→G | Overall | SPAP | Cross − within, 3 networks per ensemble | 10,491 | +0.013 [−0.003, +0.029] | — |
| Deployment, ResNet1D-SE band-limited | M→G | Overall | log NT-proBNP | Cross-vendor, 3 networks | 9,566 | 0.538 [0.523, 0.551] | — |
| Deployment, ResNet1D-SE band-limited | M→G | Overall | log NT-proBNP | Cross − within, 3 networks per ensemble | 9,566 | −0.009 [−0.016, −0.001] | — |
| Deployment, ResNet1D-SE band-limited | M→G | Overall | LVEF | Cross-vendor, 3 networks | 10,491 | 0.574 [0.557, 0.590] | — |

| Analysis | Direction | Cohort | Endpoint | Condition or contrast | Target n | Estimate [95% CI] | Holm P |
|---|---|---|---|---|---|---|---|
| Deployment, ResNet1D-SE band-limited | M→G | Overall | LVEF | Cross − within, 3 networks per ensemble | 10,491 | +0.007 [−0.001, +0.016] | — |
| Deployment, ResNet1D-SE band-limited | M→G | Overall | NYHA III–IV | Cross-vendor, 3 networks | 10,491 | 0.743 [0.733, 0.753] | — |
| Deployment, ResNet1D-SE band-limited | M→G | Overall | NYHA III–IV | Cross − within, 3 networks per ensemble | 10,491 | +0.002 [−0.002, +0.005] | — |
| Centred commonality | G→M | Overall | log NT-proBNP | Demographics baseline | 9,784 | −0.024 [−0.031, −0.017] | — |
| Centred commonality | G→M | Overall | log NT-proBNP | DL | 9,784 | +0.169 [+0.156, +0.181] | — |
| Centred commonality | G→M | Overall | log NT-proBNP | Filling | 9,784 | +0.018 [+0.013, +0.023] | — |
| Centred commonality | G→M | Overall | log NT-proBNP | Systolic | 9,784 | +0.006 [+0.004, +0.008] | — |
| Centred commonality | G→M | Overall | log NT-proBNP | DL+Filling | 9,784 | +0.116 [+0.105, +0.126] | — |
| Centred commonality | G→M | Overall | log NT-proBNP | DL+Systolic | 9,784 | +0.060 [+0.052, +0.067] | — |
| Centred commonality | G→M | Overall | log NT-proBNP | Filling+Systolic | 9,784 | +0.002 [+0.000, +0.005] | — |
| Centred commonality | G→M | Overall | log NT-proBNP | DL+Filling+Systolic | 9,784 | +0.202 [+0.189, +0.215] | — |
| Centred commonality | G→M | Preserved EF | log NT-proBNP | Demographics baseline | 7,330 | −0.020 [−0.031, −0.008] | — |
| Centred commonality | G→M | Preserved EF | log NT-proBNP | DL | 7,330 | +0.211 [+0.194, +0.227] | — |
| Centred commonality | G→M | Preserved EF | log NT-proBNP | Filling | 7,330 | +0.023 [+0.017, +0.030] | — |
| Centred commonality | G→M | Preserved EF | log NT-proBNP | Systolic | 7,330 | +0.005 [+0.003, +0.007] | — |
| Centred commonality | G→M | Preserved EF | log NT-proBNP | DL+Filling | 7,330 | +0.157 [+0.143, +0.171] | — |
| Centred commonality | G→M | Preserved EF | log NT-proBNP | DL+Systolic | 7,330 | +0.018 [+0.014, +0.022] | — |
| Centred commonality | G→M | Preserved EF | log NT-proBNP | Filling+Systolic | 7,330 | +0.008 [+0.004, +0.011] | — |
| Centred commonality | G→M | Preserved EF | log NT-proBNP | DL+Filling+Systolic | 7,330 | +0.066 [+0.056, +0.076] | — |
| Centred commonality | M→G | Overall | log NT-proBNP | Demographics baseline | 9,566 | +0.002 [+0.002, +0.003] | — |
| Centred commonality | M→G | Overall | log NT-proBNP | DL | 9,566 | +0.171 [+0.159, +0.183] | — |
| Centred commonality | M→G | Overall | log NT-proBNP | Filling | 9,566 | +0.026 [+0.022, +0.030] | — |
| Centred commonality | M→G | Overall | log NT-proBNP | Systolic | 9,566 | +0.005 [+0.003, +0.006] | — |
| Centred commonality | M→G | Overall | log NT-proBNP | DL+Filling | 9,566 | +0.112 [+0.103, +0.121] | — |
| Centred commonality | M→G | Overall | log NT-proBNP | DL+Systolic | 9,566 | +0.069 [+0.062, +0.077] | — |
| Centred commonality | M→G | Overall | log NT-proBNP | Filling+Systolic | 9,566 | +0.001 [−0.001, +0.003] | — |
| Centred commonality | M→G | Overall | log NT-proBNP | DL+Filling+Systolic | 9,566 | +0.198 [+0.187, +0.210] | — |
| Centred commonality | M→G | Preserved EF | log NT-proBNP | Demographics baseline | 7,790 | +0.029 [+0.024, +0.033] | — |
| Centred commonality | M→G | Preserved EF | log NT-proBNP | DL | 7,790 | +0.212 [+0.196, +0.228] | — |
| Centred commonality | M→G | Preserved EF | log NT-proBNP | Filling | 7,790 | +0.034 [+0.028, +0.039] | — |
| Centred commonality | M→G | Preserved EF | log NT-proBNP | Systolic | 7,790 | +0.002 [−0.001, +0.005] | — |
| Centred commonality | M→G | Preserved EF | log NT-proBNP | DL+Filling | 7,790 | +0.141 [+0.129, +0.154] | — |
| Centred commonality | M→G | Preserved EF | log NT-proBNP | DL+Systolic | 7,790 | +0.017 [+0.012, +0.022] | — |
| Centred commonality | M→G | Preserved EF | log NT-proBNP | Filling+Systolic | 7,790 | +0.003 [+0.000, +0.005] | — |
| Centred commonality | M→G | Preserved EF | log NT-proBNP | DL+Filling+Systolic | 7,790 | +0.049 [+0.040, +0.058] | — |

Occlusion scores report intact minus altered input. Reduced-lead contrasts report reduced minus intact unless otherwise stated. Scores are $R^2$ for continuous endpoints and AUROC for NYHA III–IV. When raw P reaches the finite bootstrap floor, Holm P is shown as an upper bound rounded up to the next hundredth. Deployment scores use the same target patients for both ensembles. The equal-size deployment rows compare a three-network cross-vendor ensemble from the retrained baseline with the three-network within-vendor OOF ensemble. This table shows band-limited ResNet1D-SE. Supplementary Data 1 contains the expanded table with results for the four network configurations where available.

**Supplementary Table S21a.** Summary of the additional analyses.

| Analysis | G→M [95% CI] | M→G [95% CI] |
|---|---|---|
| Same-patient change: Spearman $\rho$ of predicted against measured change | 0.45 [0.32, 0.56] | 0.40 [0.27, 0.52] |
| Same-patient change: error against no change (MAE difference) | −0.027 [−0.079, +0.025] | −0.015 [−0.064, +0.032] |
| Same-patient change: slope of predicted on measured change | 0.39 [0.28, 0.51] | 0.35 [0.24, 0.45] |
| Agreement of the two vendors’ scores: ICC(A,1), 216 pairs | 0.78 [0.71, 0.84] | 0.80 [0.73, 0.85] |
| Irregular against sinus rhythm: standardised MAE difference | −0.044 [−0.078, −0.010] | −0.034 [−0.069, +0.000] |
| Multi-window averaging: MAE gain, vendor M | +0.003 [+0.002, +0.004] | not scored |
| Cost of moving between the two cohorts, 3 against 3 networks: $R^2$ difference | −0.041 [−0.050, −0.033] | −0.013 [−0.021, −0.005] |
| Normalisation, no re-estimation: $R^2$ difference to own-vendor, 80% scoring subset | −0.037 [−0.047, −0.028] | −0.011 [−0.020, −0.002] |

| Analysis | G→M [95% CI] | M→G [95% CI] |
| --- | --- | --- |
| Normalisation, first layers re-estimated: $R^2$ difference | −0.083 [−0.096, −0.071] | −0.079 [−0.092, −0.066] |
| Normalisation, all layers re-estimated: $R^2$ difference | −0.144 [−0.159, −0.129] | −0.156 [−0.174, −0.138] |
| Threshold migration, expected sensitivity: sensitivity minus goal, 4 cells per direction | −1.6 to −0.7 pp | +0.2 to +0.6 pp |
| NYHA III–IV: AUROC gain, echocardiography plus ECG minus echocardiography | +0.016 [+0.012, +0.020] | +0.016 [+0.013, +0.020] |

Estimates with 95% patient-bootstrap intervals (10,000 replicates). $R^2$ and AUROC differences are other-vendor (or augmented) minus reference. The same-patient change rows use the 193 patients with exact NT-proBNP on both examinations; the ICC row uses all 216 patients examined on both vendors (the ICC of the 193 patients is in Supplementary Table S29, Panel 1). Full results are in Supplementary Table S21; the multi-window analysis, with strata by the number of windows and by rhythm, is in Supplementary Table S23 and training variants are in Supplementary Table S24. MAE, mean absolute error; ICC, intraclass correlation.

**Supplementary Table S21.** Additional analyses: estimates and intervals in both directions.

| Analysis | Direction | Statistic | Estimate [95% CI] | n |
| --- | --- | --- | --- | --- |
| Same-patient change, two vendors | G→M | Spearman $\rho$, predicted vs measured change | 0.450 [0.323, 0.563] | 193 |
| Same-patient change, two vendors | G→M | MAE of predicted change minus MAE of no change | −0.027 [−0.079, +0.025] | 193 |
| Same-patient change, two vendors | G→M | OLS slope of predicted on measured change | 0.392 [0.279, 0.507] | 193 |
| Same-patient agreement, two vendors | G→M | Mean of predicted minus measured change | +0.049 [−0.024, +0.121] | 193 |
| Same-patient agreement, two vendors | G→M | ICC(A,1) between the two vendors’ scores | 0.781 [0.706, 0.844] | 216 |
| Same-patient change, two vendors | M→G | Spearman $\rho$, predicted vs measured change | 0.402 [0.268, 0.522] | 193 |
| Same-patient change, two vendors | M→G | MAE of predicted change minus MAE of no change | −0.015 [−0.064, +0.032] | 193 |
| Same-patient change, two vendors | M→G | OLS slope of predicted on measured change | 0.346 [0.238, 0.454] | 193 |
| Same-patient agreement, two vendors | M→G | Mean of predicted minus measured change | +0.054 [−0.020, +0.126] | 193 |
| Same-patient agreement, two vendors | M→G | ICC(A,1) between the two vendors’ scores | 0.796 [0.731, 0.847] | 216 |
| Same-vendor repeats | G→M | Spearman $\rho$ | 0.497 [0.408, 0.574] | 371 |
| Same-vendor repeats | G→M | MAE of predicted change minus MAE of no change | −0.029 [−0.064, +0.005] | 371 |
| Same-vendor repeats | G→M | OLS slope | 0.475 [0.392, 0.559] | 371 |
| Same-vendor repeats | M→G | Spearman $\rho$ | 0.391 [0.299, 0.479] | 381 |
| Same-vendor repeats | M→G | MAE of predicted change minus MAE of no change | −0.019 [−0.049, +0.012] | 381 |
| Same-vendor repeats | M→G | OLS slope | 0.293 [0.229, 0.358] | 381 |
| Irregular vs sinus rhythm, error | G→M | MAE irregular minus MAE sinus (standardised to the irregular-group NT-proBNP bins) | −0.044 [−0.078, −0.010] | 457 |
| Irregular vs sinus rhythm, error | M→G | MAE irregular minus MAE sinus (standardised to the irregular-group NT-proBNP bins) | −0.034 [−0.069, +0.000] | 320 |
| Irregular vs sinus rhythm, nearest-neighbour match | G→M | MAE irregular minus MAE matched sinus, ties to the smaller record number | −0.027 [−0.070, 0.033] | 457 |
| Irregular vs sinus rhythm, nearest-neighbour match | M→G | MAE irregular minus MAE matched sinus, ties to the smaller record number | −0.029 [−0.086, 0.021] | 320 |
| Multi-window averaging (target vendor M) | G→M | MAE first window minus MAE multi-window | +0.003 [+0.002, +0.004] | 9,784 |
| Cost of moving between the two cohorts, 3 vs 3 networks | G→M | $R^2$ other-vendor minus own-vendor out-of-fold | −0.041 [−0.050, −0.033] | 9,784 |
| Cost of moving between the two cohorts, 3 vs 3 networks | M→G | $R^2$ other-vendor minus own-vendor out-of-fold | −0.013 [−0.021, −0.005] | 9,566 |
| Normalisation re-estimation: first layers | G→M | $R^2$ adapted minus own-vendor, 3 networks | −0.083 [−0.096, −0.071] | 7,877 |
| Normalisation re-estimation: first layers | M→G | $R^2$ adapted minus own-vendor, 3 networks | −0.079 [−0.092, −0.066] | 7,689 |
| Normalisation re-estimation: all layers | G→M | $R^2$ adapted minus own-vendor, 3 networks | −0.144 [−0.159, −0.129] | 7,877 |
| Normalisation re-estimation: all layers | M→G | $R^2$ adapted minus own-vendor, 3 networks | −0.156 [−0.174, −0.138] | 7,689 |
| Normalisation re-estimation: none | G→M | $R^2$ adapted minus own-vendor, 3 networks | −0.037 [−0.047, −0.028] | 7,877 |
| Normalisation re-estimation: none | M→G | $R^2$ adapted minus own-vendor, 3 networks | −0.011 [−0.020, −0.002] | 7,689 |
| Normalisation re-estimation: first layers, gain over none | G→M | $R^2$ adapted minus $R^2$ without adaptation | −0.046 [−0.051, −0.041] | 7,877 |
| Normalisation re-estimation: first layers, gain over none | M→G | $R^2$ adapted minus $R^2$ without adaptation | −0.067 [−0.075, −0.060] | 7,689 |
| Normalisation re-estimation: all layers, gain over none | G→M | $R^2$ adapted minus $R^2$ without adaptation | −0.107 [−0.116, −0.099] | 7,877 |
| Normalisation re-estimation: all layers, gain over none | M→G | $R^2$ adapted minus $R^2$ without adaptation | −0.144 [−0.157, −0.132] | 7,689 |
| Threshold migration, expected-sensitivity method: ≥125 pg/mL, target 95% | G→M | Measured sensitivity vs target | +0.943 [+0.934, +0.950] | 8,404 |
| Threshold migration, expected-sensitivity method: ≥125 pg/mL, target 90% | G→M | Measured sensitivity vs target | +0.885 [+0.872, +0.899] | 8,404 |

| **Analysis** | **Direction** | **Statistic** | **Estimate [95% CI]** | **n** |
|---|---|---|---|---|
| Threshold migration, expected-sensitivity method: ≥300 pg/mL, target 95% | G→M | Measured sensitivity vs target | +0.938 [+0.926, +0.946] | 8,404 |
| Threshold migration, expected-sensitivity method: ≥300 pg/mL, target 90% | G→M | Measured sensitivity vs target | +0.884 [+0.865, +0.898] | 8,404 |
| Threshold migration, expected-sensitivity method: ≥125 pg/mL, target 95% | M→G | Measured sensitivity vs target | +0.955 [+0.943, +0.962] | 8,426 |
| Threshold migration, expected-sensitivity method: ≥125 pg/mL, target 90% | M→G | Measured sensitivity vs target | +0.902 [+0.887, +0.915] | 8,426 |
| Threshold migration, expected-sensitivity method: ≥300 pg/mL, target 95% | M→G | Measured sensitivity vs target | +0.952 [+0.938, +0.961] | 8,426 |
| Threshold migration, expected-sensitivity method: ≥300 pg/mL, target 90% | M→G | Measured sensitivity vs target | +0.906 [+0.888, +0.919] | 8,426 |
| Direct threshold transfer, 95% target (≥300 pg/mL) | G→M | Sensitivity | 0.974 | |
| Direct threshold transfer, 95% target (≥300 pg/mL) | M→G | Sensitivity | 0.894 | |
| Direct threshold transfer, 95% target (≥125 pg/mL) | G→M | Sensitivity | 0.974 | |
| Direct threshold transfer, 95% target (≥125 pg/mL) | M→G | Sensitivity | 0.897 | |
| Expected-sensitivity method, 95% target (≥300 pg/mL) | G→M | Sensitivity | 0.938 | |
| Expected-sensitivity method, 95% target (≥300 pg/mL) | M→G | Sensitivity | 0.952 | |
| Expected-sensitivity method, 95% target (≥125 pg/mL) | G→M | Sensitivity | 0.943 | |
| Expected-sensitivity method, 95% target (≥125 pg/mL) | M→G | Sensitivity | 0.955 | |
| Threshold migration with 9-network scale (sensitivity analysis): ≥125 pg/mL, target 95% | G→M | Measured sensitivity vs target | +0.944 [+0.932, +0.953] | 8,404 |
| Threshold migration with 9-network scale (sensitivity analysis): ≥125 pg/mL, target 90% | G→M | Measured sensitivity vs target | +0.890 [+0.876, +0.905] | 8,404 |
| Threshold migration with 9-network scale (sensitivity analysis): ≥300 pg/mL, target 95% | G→M | Measured sensitivity vs target | +0.941 [+0.931, +0.951] | 8,404 |
| Threshold migration with 9-network scale (sensitivity analysis): ≥300 pg/mL, target 90% | G→M | Measured sensitivity vs target | +0.888 [+0.869, +0.901] | 8,404 |
| Threshold migration with 9-network scale (sensitivity analysis): ≥125 pg/mL, target 95% | M→G | Measured sensitivity vs target | +0.955 [+0.945, +0.964] | 8,426 |
| Threshold migration with 9-network scale (sensitivity analysis): ≥125 pg/mL, target 90% | M→G | Measured sensitivity vs target | +0.905 [+0.889, +0.916] | 8,426 |
| Threshold migration with 9-network scale (sensitivity analysis): ≥300 pg/mL, target 95% | M→G | Measured sensitivity vs target | +0.954 [+0.941, +0.963] | 8,426 |
| Threshold migration with 9-network scale (sensitivity analysis): ≥300 pg/mL, target 90% | M→G | Measured sensitivity vs target | +0.912 [+0.893, +0.925] | 8,426 |
| NYHA III–IV, ECG on top of echocardiography | G→M | AUROC gain, echo+ECG minus echo | +0.016 [+0.012, +0.020] | 10,491 |
| NYHA III–IV, exposure-excluded sensitivity | G→M | AUROC gain | +0.015 [+0.011, +0.020] | 9,505 |
| NYHA III–IV, ECG on top of echocardiography | M→G | AUROC gain, echo+ECG minus echo | +0.016 [+0.013, +0.020] | 10,437 |
| NYHA III–IV, exposure-excluded sensitivity | M→G | AUROC gain | +0.017 [+0.013, +0.021] | 9,501 |
| NYHA increment, nested variant V1b (same-seed ECG network) | G→M | AUROC gain | +0.015 [+0.011, +0.019] | 10,491 |
| NYHA increment, nested variant V1a (three-seed mean ECG network) | G→M | AUROC gain | +0.014 [+0.010, +0.018] | 10,491 |
| NYHA increment, fully nested variant V2 (opposite-vendor ECG network) | G→M | AUROC gain | +0.017 [+0.013, +0.022] | 10,491 |
| NYHA increment, nested variant V1b (same-seed ECG network) | M→G | AUROC gain | +0.016 [+0.012, +0.019] | 10,437 |
| NYHA increment, nested variant V1a (three-seed mean ECG network) | M→G | AUROC gain | +0.014 [+0.011, +0.019] | 10,437 |
| NYHA increment, fully nested variant V2 (opposite-vendor ECG network) | M→G | AUROC gain | +0.015 [+0.011, +0.018] | 10,437 |
| Censored-likelihood NT-proBNP head | G→M | Test NLL difference (negative = better) | −0.017 [−0.021, −0.014] | 10,437 |
| Censored-likelihood NT-proBNP head | G→M | MAE difference, exact values | +0.002 [+0.001, +0.003] | 9,784 |
| Censored-likelihood NT-proBNP head | M→G | Test NLL difference (negative = better) | −0.003 [−0.007, +0.000] | 10,491 |
| Censored-likelihood NT-proBNP head | M→G | MAE difference, exact values | −0.002 [−0.003, +0.000] | 9,566 |
| NYHA ordinal head vs binary head | G→M | AUROC difference | −0.002 [−0.003, −0.001] | 10,437 |
| NYHA ordinal head vs binary echocardiographic HGB | G→M | AUROC difference | −0.009 [−0.017, −0.001] | 10,437 |
| NYHA ordinal head vs ordinal echocardiographic HGB | G→M | AUROC difference | −0.009 [−0.016, −0.001] | 10,437 |

| Analysis | Direction | Statistic | Estimate [95% CI] | n |
|---|---|---|---|---|
| NYHA binary head vs binary echocardiographic HGB | G→M | AUROC difference | −0.007 [−0.015, +0.001] | 10,437 |
| NYHA binary head vs ordinal echocardiographic HGB | G→M | AUROC difference | −0.007 [−0.015, +0.001] | 10,437 |
| NYHA ordinal head vs binary head | M→G | AUROC difference | −0.001 [−0.002, +0.001] | 10,491 |
| NYHA ordinal head vs binary echocardiographic HGB | M→G | AUROC difference | +0.004 [−0.004, +0.012] | 10,491 |
| NYHA ordinal head vs ordinal echocardiographic HGB | M→G | AUROC difference | +0.004 [−0.004, +0.012] | 10,491 |
| NYHA binary head vs binary echocardiographic HGB | M→G | AUROC difference | +0.005 [−0.003, +0.013] | 10,491 |
| NYHA binary head vs ordinal echocardiographic HGB | M→G | AUROC difference | +0.005 [−0.003, +0.013] | 10,491 |
| SPAP two-part head, patients not reported as 21 mmHg | G→M | MAE difference (negative = better) | +0.078 [+0.044, +0.113] | 7,121 |
| SPAP two-part head, patients not reported as 21 mmHg | G→M | $R^2$ difference | −0.023 [−0.029, −0.016] | 7,121 |
| SPAP two-part head, all patients | G→M | MAE difference | +0.075 [+0.050, +0.101] | 10,437 |
| SPAP two-part head, patients not reported as 21 mmHg | M→G | MAE difference (negative = better) | +0.019 [−0.009, +0.047] | 5,507 |
| SPAP two-part head, patients not reported as 21 mmHg | M→G | $R^2$ difference | −0.010 [−0.015, −0.004] | 5,507 |
| SPAP two-part head, all patients | M→G | MAE difference | −0.002 [−0.020, +0.015] | 10,491 |
| Baseline recipe minus main | G→M | $R^2$ difference, target NT-proBNP | +0.017 [+0.014, +0.021] | 9,784 |
| Extended recipe minus main | G→M | $R^2$ difference, target NT-proBNP | +0.015 [+0.010, +0.019] | 9,784 |
| Extended minus baseline recipe | G→M | $R^2$ difference, target NT-proBNP | −0.003 [−0.006, +0.000] | 9,784 |
| Extended recipe minus its repeat training | G→M | $R^2$ difference, target NT-proBNP | +0.015 [+0.012, +0.018] | 9,784 |
| Baseline recipe minus main | M→G | $R^2$ difference, target NT-proBNP | +0.012 [+0.009, +0.015] | 9,566 |
| Extended recipe minus main | M→G | $R^2$ difference, target NT-proBNP | +0.016 [+0.011, +0.020] | 9,566 |
| Extended minus baseline recipe | M→G | $R^2$ difference, target NT-proBNP | +0.004 [+0.000, +0.008] | 9,566 |
| Extended recipe minus its repeat training | M→G | $R^2$ difference, target NT-proBNP | −0.008 [−0.011, −0.006] | 9,566 |
| Extended recipe, improvement | G→M | Source out-of-fold $R^2$, extended minus main | +0.011 | 9,566 |
| Extended recipe, repeat consistency | G→M | Absolute source $R^2$ gap between two seed groups | 0.004 | 9,566 |
| Extended recipe, improvement | M→G | Source out-of-fold $R^2$, extended minus main | −0.004 | 9,784 |
| Extended recipe, repeat consistency | M→G | Absolute source $R^2$ gap between two seed groups | 0.014 | 9,784 |
| Rhythm-weighted retraining | G→M | MAE difference in irregular rhythm | −0.011 [−0.021, −0.003] | 457 |
| Rhythm-weighted retraining | G→M | MAE difference, all adults | −0.007 [−0.008, −0.005] | 9,784 |
| Rhythm-weighted retraining | M→G | MAE difference in irregular rhythm | +0.007 [−0.002, +0.015] | 320 |
| Rhythm-weighted retraining | M→G | MAE difference, all adults | +0.001 [+0.000, +0.002] | 9,566 |
| Lead-I distillation | G→M | $R^2$ distilled minus not distilled | +0.010 [+0.007, +0.013] | 9,784 |
| Lead-I distillation | G→M | $R^2$ of lead-I model / $R^2$ of 12-lead main model | 0.781 [0.757, 0.805] | 9,784 |
| Lead-I distillation | M→G | $R^2$ distilled minus not distilled | +0.007 [+0.004, +0.010] | 9,566 |
| Lead-I distillation | M→G | $R^2$ of lead-I model / $R^2$ of 12-lead main model | 0.745 [0.724, 0.765] | 9,566 |

One row per direction and statistic. Intervals are 95% patient-bootstrap intervals (10,000 replicates). The ICC rows use all 216 patients examined on both vendors; the change statistics use the 193 of them with exact NT-proBNP on both examinations (Supplementary Table S29). The n of the normalisation $R^2$ rows is the number of 80% scoring-subset patients with exact NT-proBNP (7,877 for G→M, 7,689 for M→G; the subset has 8,404 and 8,426 patients). NYHA head rows give the AUROC of the NYHA head minus that of the stated echocardiographic HGB model; “ordinal” and “binary” name the NYHA head or the HGB model trained on the ordinal class or on class III–IV. MAE, mean absolute error; ICC, intraclass correlation; OLS, ordinary least squares.

**Supplementary Table S22.** Normalisation re-estimation on the target vendor.

| Condition | Direction | $R^2$ difference to own-vendor model [95% CI] | Gain over no re-estimation [95% CI] |
|---|---|---|---|
| No re-estimation (unadapted statistics) | G→M | −0.037 [−0.047, −0.028] | — |
| No re-estimation (unadapted statistics) | M→G | −0.011 [−0.020, −0.002] | — |
| First layers re-estimated | G→M | −0.083 [−0.096, −0.071] | −0.046 [−0.051, −0.041] |
| First layers re-estimated | M→G | −0.079 [−0.092, −0.066] | −0.067 [−0.075, −0.060] |
| All layers re-estimated | G→M | −0.144 [−0.159, −0.129] | −0.107 [−0.116, −0.099] |
| All layers re-estimated | M→G | −0.156 [−0.174, −0.138] | −0.144 [−0.157, −0.132] |

Three-network ensembles of the band-limited ResNet1D-SE trained on the source vendor and evaluated on the target vendor after re-estimating the batch-normalisation statistics on the unlabelled adaptation set (20% of the target patients), compared with the three-network within-vendor out-of-fold ensemble on the 80% scoring split of the target patients. A negative difference means the cross-vendor model is worse. Re-estimation of the normalisation statistics did not close the gap; it widened it in both directions.

**Supplementary Table S22b.** Decomposition of the change in $R^2$ when normalisation statistics are re-estimated on the target vendor (Supplementary Table S22).

| Condition | Direction | Mean estimate minus measured, log10 | $r^2$ | Mean-bias penalty | Slope penalty | $R^2$ | Change in $R^2$ vs unadapted statistics [95% CI] | Share of the change from the mean-bias penalty, % [95% CI] |
| --- | --- | --- | --- | --- | --- | --- | --- | --- |
| No re-estimation (unadapted statistics) | G→M | −0.090 | 0.511 | 0.011 | 0.003 | 0.496 | — | — |
| No re-estimation (unadapted statistics) | M→G | +0.055 | 0.541 | 0.004 | 0.001 | 0.536 | — | — |
| First layers re-estimated | G→M | −0.188 | 0.501 | 0.050 | 0.001 | 0.450 | −0.046 [−0.051, −0.041] | 84 [78, 90] |
| First layers re-estimated | M→G | +0.202 | 0.530 | 0.062 | 0.000 | 0.468 | −0.067 [−0.075, −0.060] | 85 [82, 89] |
| All layers re-estimated | G→M | −0.274 | 0.494 | 0.105 | 0.000 | 0.389 | −0.107 [−0.116, −0.099] | 88 [84, 92] |
| All layers re-estimated | M→G | +0.298 | 0.525 | 0.134 | 0.000 | 0.391 | −0.144 [−0.158, −0.132] | 90 [87, 92] |

Same three-network cross-vendor ensembles and 80% scoring split as Supplementary Table S22, restricted to patients with exact NT-proBNP (7,877 for G→M and 7,689 for M→G); the $R^2$ of the unadapted and adapted networks reproduces Supplementary Table S22 to $10^{-9}$. $R^2 = r^2 -$ mean-bias penalty − slope penalty, where $r^2$ is the squared correlation of estimate and measured value (the $R^2$ that a linear recalibration on these patients would reach), the mean-bias penalty is the squared difference between the mean estimate and the mean measured value divided by the variance of the measured values, and the slope penalty is the variance of the estimate times the squared deviation of the calibration slope from 1, divided by the same variance. The share is the increase of the mean-bias penalty relative to the unadapted statistics divided by the loss of $R^2$; intervals are percentile 95% CIs from 10,000 patient bootstrap replicates. They come from a separate resampling of these patients, so the lower limit of the all-layer change in M→G is −0.158 here and −0.157 in Supplementary Table S22 (point estimate and upper limit identical).

**Supplementary Table S23.** Multi-window averaging of the vendor-M score (G→M).

| Subset | n | MAE first window | MAE multi-window | MAE gain [95% CI] | $R^2$ first window | $R^2$ multi-window | $R^2$ gain [95% CI] |
| --- | --- | --- | --- | --- | --- | --- | --- |
| All scored patients | 9,784 | 0.450 | 0.448 | +0.003 [+0.002, +0.004] | 0.514 | 0.520 | +0.006 [+0.004, +0.008] |
| ≥ 2 windows pass | 8,601 | 0.444 | 0.440 | +0.003 [+0.002, +0.004] | 0.520 | 0.526 | +0.007 [+0.004, +0.009] |
| 3 windows pass | 5,780 | 0.424 | 0.421 | +0.003 [+0.002, +0.005] | 0.540 | 0.547 | +0.007 [+0.004, +0.010] |
| Sinus rhythm | 8,295 | 0.450 | 0.447 | +0.002 [+0.001, +0.003] | 0.523 | 0.528 | +0.005 [+0.003, +0.007] |
| Irregular rhythm | 457 | 0.455 | 0.450 | +0.005 [−0.003, +0.013] | −0.071 | −0.053 | +0.018 [−0.011, +0.051] |
| 3 windows, sinus rhythm | 4,880 | 0.421 | 0.419 | +0.003 [+0.001, +0.004] | 0.544 | 0.551 | +0.007 [+0.004, +0.010] |
| 3 windows, irregular rhythm | 278 | 0.439 | 0.434 | +0.005 [−0.006, +0.017] | −0.137 | −0.111 | +0.027 [−0.023, +0.085] |

Score of the source-vendor-G ensemble on vendor-M records, using the first window or the mean over the windows of the same record that pass the quality filter. Gains are first-window minus multi-window MAE and multi-window minus first-window $R^2$ (positive = multi-window better). The gain was 0.003 log10 (under 1% of the error). M→G was not scored. Intervals are 95% patient-bootstrap intervals (10,000 replicates).

**Supplementary Table S24.** Training variants.

| Item | Direction | Statistic | Estimate [95% CI] |
| --- | --- | --- | --- |
| Censored-likelihood NT-proBNP head | G→M | Test NLL difference (negative = better) | −0.017 [−0.021, −0.014] |
| Censored-likelihood NT-proBNP head | G→M | MAE difference, exact values | +0.002 [+0.001, +0.003] |
| Censored-likelihood NT-proBNP head | M→G | Test NLL difference (negative = better) | −0.003 [−0.007, +0.000] |
| Censored-likelihood NT-proBNP head | M→G | MAE difference, exact values | −0.002 [−0.003, +0.000] |
| NYHA ordinal head vs binary head | G→M | AUROC difference | −0.002 [−0.003, −0.001] |
| NYHA ordinal head vs binary echocardiographic HGB | G→M | AUROC difference | −0.009 [−0.017, −0.001] |
| NYHA ordinal head vs ordinal echocardiographic HGB | G→M | AUROC difference | −0.009 [−0.016, −0.001] |
| NYHA binary head vs binary echocardiographic HGB | G→M | AUROC difference | −0.007 [−0.015, +0.001] |
| NYHA binary head vs ordinal echocardiographic HGB | G→M | AUROC difference | −0.007 [−0.015, +0.001] |
| NYHA ordinal head vs binary head | M→G | AUROC difference | −0.001 [−0.002, +0.001] |
| NYHA ordinal head vs binary echocardiographic HGB | M→G | AUROC difference | +0.004 [−0.004, +0.012] |
| NYHA ordinal head vs ordinal echocardiographic HGB | M→G | AUROC difference | +0.004 [−0.004, +0.012] |
| NYHA binary head vs binary echocardiographic HGB | M→G | AUROC difference | +0.005 [−0.003, +0.013] |
| NYHA binary head vs ordinal echocardiographic HGB | M→G | AUROC difference | +0.005 [−0.003, +0.013] |
| SPAP two-part head, patients not reported as 21 mmHg | G→M | MAE difference (negative = better) | +0.078 [+0.044, +0.113] |

| Item | Direction | Statistic | Estimate [95% CI] |
|---|---|---|---|
| SPAP two-part head, patients not reported as 21 mmHg | G→M | $R^2$ difference | −0.023 [−0.029, −0.016] |
| SPAP two-part head, all patients | G→M | MAE difference | +0.075 [+0.050, +0.101] |
| SPAP two-part head, patients not reported as 21 mmHg | M→G | MAE difference (negative = better) | +0.019 [−0.009, +0.047] |
| SPAP two-part head, patients not reported as 21 mmHg | M→G | $R^2$ difference | −0.010 [−0.015, −0.004] |
| SPAP two-part head, all patients | M→G | MAE difference | −0.002 [−0.020, +0.015] |
| Baseline recipe minus main | G→M | $R^2$ difference, target NT-proBNP | +0.017 [+0.014, +0.021] |
| Extended recipe minus main | G→M | $R^2$ difference, target NT-proBNP | +0.015 [+0.010, +0.019] |
| Extended minus baseline recipe | G→M | $R^2$ difference, target NT-proBNP | −0.003 [−0.006, +0.000] |
| Extended recipe minus its repeat training | G→M | $R^2$ difference, target NT-proBNP | +0.015 [+0.012, +0.018] |
| Baseline recipe minus main | M→G | $R^2$ difference, target NT-proBNP | +0.012 [+0.009, +0.015] |
| Extended recipe minus main | M→G | $R^2$ difference, target NT-proBNP | +0.016 [+0.011, +0.020] |
| Extended minus baseline recipe | M→G | $R^2$ difference, target NT-proBNP | +0.004 [+0.000, +0.008] |
| Extended recipe minus its repeat training | M→G | $R^2$ difference, target NT-proBNP | −0.008 [−0.011, −0.006] |
| Extended recipe, improvement | G→M | Source out-of-fold $R^2$, extended minus main | +0.011 |
| Extended recipe, repeat consistency | G→M | Absolute source $R^2$ gap between two seed groups | +0.004 |
| Extended recipe, improvement | M→G | Source out-of-fold $R^2$, extended minus main | −0.004 |
| Extended recipe, repeat consistency | M→G | Absolute source $R^2$ gap between two seed groups | +0.014 |
| Rhythm-weighted retraining | G→M | MAE difference in irregular rhythm | −0.011 [−0.021, −0.003] |
| Rhythm-weighted retraining | G→M | MAE difference, all adults | −0.007 [−0.008, −0.005] |
| Rhythm-weighted retraining | M→G | MAE difference in irregular rhythm | +0.007 [−0.002, +0.015] |
| Rhythm-weighted retraining | M→G | MAE difference, all adults | +0.001 [+0.000, +0.002] |
| Lead-I distillation | G→M | $R^2$ distilled minus not distilled | +0.010 [+0.007, +0.013] |
| Lead-I distillation | G→M | $R^2$ of lead-I model / $R^2$ of 12-lead main model | +0.781 [+0.757, +0.805] |
| Lead-I distillation | M→G | $R^2$ distilled minus not distilled | +0.007 [+0.004, +0.010] |
| Lead-I distillation | M→G | $R^2$ of lead-I model / $R^2$ of 12-lead main model | +0.745 [+0.724, +0.765] |

One row per direction and statistic, with 95% patient-bootstrap intervals; training randomness is given in Supplementary Table S25.

**Supplementary Table S25.** Training randomness of the target-vendor score.

| Group | Direction | Run | $R^2$ | Centred $R^2$ | Mean bias | MAE | AUROC ≥300 pg/mL |
|---|---|---|---|---|---|---|---|
| Main configuration, single seed (3 networks) | G→M | seed 730101 | 0.505 | 0.516 | −0.092 | 0.455 | 0.883 |
| Main configuration, single seed (3 networks) | G→M | seed 730102 | 0.500 | 0.511 | −0.088 | 0.455 | 0.884 |
| Main configuration, single seed (3 networks) | G→M | seed 730103 | 0.511 | 0.523 | −0.094 | 0.454 | 0.886 |
| Main configuration, single seed (3 networks) | G→M | Range (max − min) | 0.010 | 0.012 | — | 0.001 | 0.002 |
| Main configuration, single seed (3 networks) | G→M | SD | 0.005 | 0.006 | — | 0.001 | 0.001 |
| 9-network ensemble | G→M | main | 0.514 | 0.526 | −0.092 | 0.450 | 0.887 |
| Training variant, 9-network ensemble | G→M | Baseline recipe | 0.532 | 0.541 | −0.081 | 0.443 | 0.890 |
| Training variant, 9-network ensemble | G→M | Extended recipe | 0.529 | 0.534 | −0.063 | 0.442 | 0.890 |
| Training variant, 9-network ensemble | G→M | Extended recipe (repeat training) | 0.514 | 0.534 | −0.120 | 0.446 | 0.890 |
| Extended recipe, two trainings (first minus repeat) | G→M | Difference (first − repeat) | 0.015 | 0.000 | +0.057 | — | — |
| Main configuration, single seed (3 networks) | M→G | seed 730101 | 0.537 | 0.539 | +0.040 | 0.431 | 0.868 |
| Main configuration, single seed (3 networks) | M→G | seed 730102 | 0.539 | 0.543 | +0.053 | 0.429 | 0.872 |
| Main configuration, single seed (3 networks) | M→G | seed 730103 | 0.532 | 0.542 | +0.079 | 0.432 | 0.871 |
| Main configuration, single seed (3 networks) | M→G | Range (max − min) | 0.007 | 0.004 | — | 0.003 | 0.004 |
| Main configuration, single seed (3 networks) | M→G | SD | 0.003 | 0.002 | — | 0.002 | 0.002 |
| 9-network ensemble | M→G | main | 0.545 | 0.550 | +0.058 | 0.426 | 0.873 |
| Training variant, 9-network ensemble | M→G | Baseline recipe | 0.557 | 0.561 | +0.054 | 0.420 | 0.877 |
| Training variant, 9-network ensemble | M→G | Extended recipe | 0.561 | 0.562 | −0.021 | 0.414 | 0.879 |
| Training variant, 9-network ensemble | M→G | Extended recipe (repeat training) | 0.569 | 0.571 | −0.039 | 0.411 | 0.882 |

| | | | | | | | |
|---|---|---|---|---|---|---|---|
| Extended recipe, two trainings (first minus repeat) | M→G | Difference (first − repeat) | −0.008 | −0.010 | +0.018 | — | — |

Scores of the cross-vendor ensembles on the target patients. Three single-seed runs of the main configuration (3 networks each) differ by 0.010 $R^2$ (G→M) and 0.007 $R^2$ (M→G); two trainings of the extended training variant differ by 0.015 and −0.008 $R^2$, with the mean bias absorbing most of it (centred $R^2$ differs by 0.000 and −0.010). Differences between recipes below about 0.01–0.015 $R^2$ are therefore inside training randomness. Centred $R^2$ removes the mean bias; mean bias is the mean of estimate minus measured log10 NT-proBNP.

**Supplementary Table S26.** Discrimination and calibration by rhythm group.

| Direction | Rhythm | Patients | Exact NT-proBNP | $R^2$ within group | MAE | Calibration slope | Intercept | Spearman $\rho$ | AUROC $\geq$300 | Sens / spec $\geq$300 | AUROC $\geq$125 | Sens / spec $\geq$125 |
|---|---|---|---|---|---|---|---|---|---|---|---|---|
| G→M | Irregular | 464 | 457 | −0.07 | 0.455 | 0.50 | +1.70 | 0.46 | 0.759 | 0.99 / 0.05 | 0.784 | 1.00 / 0.06 |
| G→M | Sinus | 8,913 | 8,295 | +0.52 | 0.450 | 0.97 | +0.18 | 0.74 | 0.883 | 0.97 / 0.34 | 0.862 | 0.97 / 0.26 |
| M→G | Irregular | 321 | 320 | +0.39 | 0.399 | 0.93 | +0.28 | 0.65 | 0.802 | 0.98 / 0.12 | 0.827 | 1.00 / 0.11 |
| M→G | Sinus | 9,287 | 8,398 | +0.54 | 0.426 | 1.07 | −0.24 | 0.70 | 0.867 | 0.88 / 0.61 | 0.821 | 0.88 / 0.48 |

Point estimates for the nine-network cross-vendor ensembles on the target patients, by ECG-derived rhythm group; intervals for these metrics are in Supplementary Table S30. In G→M the irregular-rhythm group has a within-group $R^2$ of −0.07 and a calibration slope of 0.50 (457 patients), against 0.52 and 0.97 in sinus rhythm: the score is not calibrated inside that group but ranks patients partly (AUROC 0.76 for 300 pg/mL and Spearman 0.46, against 0.88 and 0.74 in sinus rhythm), although its mean error is similar (Supplementary Table S19). In M→G the irregular group keeps $R^2$ 0.39 and slope 0.93 (320 patients).

**Supplementary Table S27.** Nested versions of the NYHA III–IV increment of the ECG over echocardiography.

| Vendor evaluated | Variant | AUROC echo | AUROC echo + ECG | Gain [95% CI] | AUROC ECG alone | n |
|---|---|---|---|---|---|---|
| G | V0: original out-of-fold replica | 0.742 | 0.758 | +0.016 [+0.012, +0.020] | 0.742 | 10,491 |
| G | V1a: three-seed-mean ECG network, outer folds of seed 730101 | 0.741 | 0.758 | +0.016 [+0.012, +0.021] | 0.742 | 10,491 |
| G | V1b: same-seed ECG network, outer folds of seed 730101 | 0.741 | 0.756 | +0.015 [+0.011, +0.019] | 0.737 | 10,491 |
| G | V1a: three-seed-mean ECG network, outer folds of seed 730102 | 0.744 | 0.760 | +0.016 [+0.012, +0.020] | 0.742 | 10,491 |
| G | V1b: same-seed ECG network, outer folds of seed 730102 | 0.744 | 0.757 | +0.013 [+0.009, +0.017] | 0.733 | 10,491 |
| G | V1a: three-seed-mean ECG network, outer folds of seed 730103 | 0.742 | 0.758 | +0.017 [+0.012, +0.021] | 0.742 | 10,491 |
| G | V1b: same-seed ECG network, outer folds of seed 730103 | 0.742 | 0.756 | +0.014 [+0.011, +0.019] | 0.736 | 10,491 |
| G | V1a: three-seed mean, average of 3 outer splits | 0.746 | 0.760 | +0.014 [+0.010, +0.018] | 0.742 | 10,491 |
| G | V2: fully nested, opposite-vendor ECG network | 0.742 | 0.760 | +0.017 [+0.013, +0.022] | 0.744 | 10,491 |
| M | V0: original out-of-fold replica | 0.730 | 0.747 | +0.016 [+0.013, +0.020] | 0.724 | 10,437 |
| M | V1a: three-seed-mean ECG network, outer folds of seed 730101 | 0.730 | 0.747 | +0.017 [+0.013, +0.021] | 0.724 | 10,437 |
| M | V1b: same-seed ECG network, outer folds of seed 730101 | 0.730 | 0.745 | +0.016 [+0.012, +0.019] | 0.720 | 10,437 |
| M | V1a: three-seed-mean ECG network, outer folds of seed 730102 | 0.731 | 0.746 | +0.016 [+0.011, +0.020] | 0.724 | 10,437 |
| M | V1b: same-seed ECG network, outer folds of seed 730102 | 0.731 | 0.744 | +0.013 [+0.010, +0.017] | 0.718 | 10,437 |
| M | V1a: three-seed-mean ECG network, outer folds of seed 730103 | 0.729 | 0.746 | +0.017 [+0.013, +0.021] | 0.724 | 10,437 |
| M | V1b: same-seed ECG network, outer folds of seed 730103 | 0.729 | 0.744 | +0.015 [+0.011, +0.019] | 0.717 | 10,437 |
| M | V1a: three-seed mean, average of 3 outer splits | 0.733 | 0.748 | +0.014 [+0.011, +0.019] | 0.724 | 10,437 |
| M | V2: fully nested, opposite-vendor ECG network | 0.730 | 0.745 | +0.015 [+0.011, +0.018] | 0.721 | 10,437 |

Rows give the vendor whose patients were evaluated (within-vendor analysis; 10,491 vendor-G and 10,437 vendor-M patients). The combiner of echocardiography and ECG score was trained on out-of-fold ECG scores in the source vendor. Variants V1a and V1b use the outer folds of the stated seed with a three-seed-mean or same-seed ECG network; V2 replaces the in-vendor ECG scores by the opposite-vendor ECG network. The gain stays between +0.013 and +0.017 across all variants and directions, with 95% lower limits above 0. In direction G→M the patients are the vendor-G source set (n = 10,491); in M→G the vendor-M source set (n = 10,437).

**Supplementary Table S28.** Operating-point migration without target labels: all routes, cells and network scales.

| Route | Direction | 125 pg/mL, goal 95% | 125 pg/mL, goal 90% | 300 pg/mL, goal 95% | 300 pg/mL, goal 90% | Cells within 2 pp (max dev., pp) / specificity range | CI below / above goal |
|---|---|---|---|---|---|---|---|
| **Panel 1. Sensitivity in the scoring patients [95% CI], target ensembles of 3 networks (primary scale)** | | | | | | | |
| Source threshold unchanged (direct transfer) | G→M | 0.974 [0.970, 0.981]‡ | 0.949 [0.941, 0.955]‡ | 0.974 [0.966, 0.979]‡ | 0.942 [0.933, 0.951]‡ | 0 of 4 (4.9) | 0 / 4 |
| | M→G | 0.897 [0.883, 0.910]† | 0.815 [0.800, 0.830]† | 0.894 [0.880, 0.908]† | 0.829 [0.813, 0.844]† | 0 of 4 (8.5) | 4 / 0 |
| Expected sensitivity, isotonic map (primary) | G→M | 0.943 [0.934, 0.950] | 0.885 [0.872, 0.899]† | 0.938 [0.926, 0.946]† | 0.884 [0.865, 0.898]† | 4 of 4 (1.6) | 3 / 0 |
| | M→G | 0.955 [0.943, 0.962] | 0.902 [0.887, 0.915] | 0.952 [0.938, 0.961] | 0.906 [0.888, 0.919] | 4 of 4 (0.6) | 0 / 0 |
| Expected sensitivity, Platt map | G→M | 0.945 [0.938, 0.953] | 0.886 [0.873, 0.901] | 0.941 [0.930, 0.950] | 0.884 [0.865, 0.898]† | 4 of 4 (1.6) | 1 / 0 |
| | M→G | 0.955 [0.946, 0.962] | 0.902 [0.891, 0.915] | 0.956 [0.947, 0.964] | 0.912 [0.899, 0.926] | 4 of 4 (1.2) | 0 / 0 |
| Expected sensitivity, isotonic, all target scores | G→M | 0.943 [0.938, 0.949]† | 0.890 [0.883, 0.898]† | 0.939 [0.932, 0.947]† | 0.890 [0.879, 0.898]† | 4 of 4 (1.1) | 4 / 0 |
| | M→G | 0.952 [0.943, 0.959] | 0.900 [0.888, 0.909] | 0.949 [0.937, 0.958] | 0.896 [0.882, 0.909] | 4 of 4 (0.4) | 0 / 0 |
| Expected sensitivity, Platt, all target scores | G→M | 0.947 [0.942, 0.953] | 0.892 [0.885, 0.899]† | 0.944 [0.937, 0.951] | 0.890 [0.880, 0.898]† | 4 of 4 (1.0) | 2 / 0 |
| | M→G | 0.952 [0.946, 0.959] | 0.901 [0.892, 0.909] | 0.954 [0.947, 0.961] | 0.906 [0.894, 0.916] | 4 of 4 (0.6) | 0 / 0 |
| Source threshold from a binomial lower bound | G→M | 0.979 [0.973, 0.984]‡ | 0.951 [0.944, 0.958]‡ | 0.977 [0.971, 0.982]‡ | 0.945 [0.937, 0.955]‡ | 0 of 4 (5.1) | 0 / 4 |
| | M→G | 0.908 [0.892, 0.918]† | 0.822 [0.807, 0.837]† | 0.904 [0.888, 0.917]† | 0.836 [0.819, 0.850]† | 0 of 4 (7.8) | 4 / 0 |
| Mixture-shift correction | G→M | 0.973 [0.966, 0.980]‡ | 0.944 [0.931, 0.955]‡ | 0.969 [0.960, 0.978]‡ | 0.934 [0.918, 0.948]‡ | 1 of 4 (4.4) | 0 / 4 |
| | M→G | 0.897 [0.875, 0.915]† | 0.815 [0.790, 0.837]† | 0.914 [0.895, 0.931]† | 0.852 [0.831, 0.870]† | 0 of 4 (8.5) | 4 / 0 |
| Prior-shift correction (BBSE), source quantile rule | G→M | 1.000 [0.999, 1.000]‡ | 1.000 [0.999, 1.000]‡ | 0.999 [0.998, 1.000]‡ | 0.998 [0.995, 1.000]‡ | 0 of 4 (10.0) | 0 / 4 |
| | M→G | 0.608 [0.552, 0.672]† | 0.526 [0.480, 0.570]† | 0.637 [0.558, 0.695]† | 0.572 [0.514, 0.618]† | 0 of 4 (37.4) | 4 / 0 |
| Prior-shift correction (BBSE), fixed 0.5 rule | G→M | 0.997 [0.989, 0.999]‡ | 0.999 [0.996, 1.000]‡ | 0.945 [0.921, 0.969] | 0.947 [0.925, 0.968]‡ | 1 of 4 (9.9) | 0 / 3 |
| | M→G | 0.534 [0.480, 0.586]† | 0.530 [0.485, 0.573]† | 0.431 [0.341, 0.491]† | 0.457 [0.400, 0.510]† | 0 of 4 (51.9) | 4 / 0 |
| Quantile mapping of target scores to source | G→M | 0.931 [0.914, 0.946]† | 0.860 [0.839, 0.881]† | 0.915 [0.898, 0.933]† | 0.837 [0.819, 0.862]† | 1 of 4 (6.3) | 4 / 0 |
| | M→G | 0.958 [0.951, 0.967]‡ | 0.915 [0.903, 0.931]‡ | 0.958 [0.949, 0.967] | 0.927 [0.914, 0.938]‡ | 3 of 4 (2.7) | 0 / 3 |
| **Panel 2. Sensitivity in the scoring patients [95% CI], target ensembles of 9 networks** | | | | | | | |
| Source threshold unchanged (direct transfer) | G→M | 0.978 [0.972, 0.983]‡ | 0.949 [0.942, 0.956]‡ | 0.975 [0.968, 0.980]‡ | 0.945 [0.935, 0.954]‡ | 0 of 4 (4.9) | 0 / 4 |
| | M→G | 0.899 [0.886, 0.913]† | 0.819 [0.805, 0.833]† | 0.899 [0.885, 0.915]† | 0.831 [0.816, 0.847]† | 0 of 4 (8.1) | 4 / 0 |
| Expected sensitivity, isotonic map (primary) | G→M | 0.944 [0.932, 0.953] | 0.890 [0.876, 0.905] | 0.941 [0.931, 0.951] | 0.888 [0.869, 0.901] | 4 of 4 (1.2) | 0 / 0 |
| | M→G | 0.955 [0.945, 0.964] | 0.905 [0.889, 0.916] | 0.954 [0.941, 0.963] | 0.912 [0.893, 0.925] | 4 of 4 (1.2) | 0 / 0 |
| Expected sensitivity, Platt map | G→M | 0.948 [0.937, 0.956] | 0.892 [0.877, 0.906] | 0.945 [0.935, 0.955] | 0.887 [0.869, 0.900] | 4 of 4 (1.3) | 0 / 0 |
| | M→G | 0.955 [0.947, 0.964] | 0.907 [0.893, 0.917] | 0.959 [0.949, 0.966] | 0.918 [0.906, 0.930]‡ | 4 of 4 (1.8) | 0 / 1 |
| Expected sensitivity, isotonic, all target scores | G→M | 0.947 [0.940, 0.952] | 0.893 [0.885, 0.901] | 0.944 [0.935, 0.950] | 0.891 [0.882, 0.900] | 4 of 4 (0.9) | 0 / 0 |
| | M→G | 0.953 [0.945, 0.960] | 0.901 [0.889, 0.911] | 0.951 [0.939, 0.960] | 0.902 [0.886, 0.915] | 4 of 4 (0.3) | 0 / 0 |
| Expected sensitivity, Platt, all target scores | G→M | 0.949 [0.944, 0.954] | 0.895 [0.888, 0.902] | 0.947 [0.940, 0.954] | 0.891 [0.882, 0.900]† | 4 of 4 (0.9) | 1 / 0 |
| | M→G | 0.953 [0.947, 0.959] | 0.902 [0.894, 0.911] | 0.956 [0.948, 0.963] | 0.912 [0.901, 0.921]‡ | 4 of 4 (1.2) | 0 / 1 |
| Source threshold from a binomial lower bound | G→M | 0.980 [0.976, 0.984]‡ | 0.953 [0.945, 0.959]‡ | 0.976 [0.972, 0.982]‡ | 0.949 [0.940, 0.958]‡ | 0 of 4 (5.3) | 0 / 4 |
| | M→G | 0.909 [0.895, 0.920]† | 0.825 [0.811, 0.839]† | 0.910 [0.894, 0.922]† | 0.840 [0.822, 0.853]† | 0 of 4 (7.5) | 4 / 0 |
| Mixture-shift correction | G→M | 0.975 [0.966, 0.982]‡ | 0.946 [0.934, 0.956]‡ | 0.968 [0.958, 0.977]‡ | 0.934 [0.919, 0.949]‡ | 1 of 4 (4.6) | 0 / 4 |
| | M→G | 0.894 [0.874, 0.914]† | 0.814 [0.792, 0.836]† | 0.914 [0.900, 0.931]† | 0.850 [0.832, 0.872]† | 0 of 4 (8.6) | 4 / 0 |
| Prior-shift correction (BBSE), source quantile rule | G→M | 1.000 [1.000, 1.000]‡ | 1.000 [0.999, 1.000]‡ | 0.999 [0.998, 1.000]‡ | 0.998 [0.996, 0.999]‡ | 0 of 4 (10.0) | 0 / 4 |
| | M→G | 0.624 [0.562, 0.682]† | 0.526 [0.480, 0.570]† | 0.645 [0.569, 0.702]† | 0.573 [0.515, 0.625]† | 0 of 4 (37.4) | 4 / 0 |

| Route | Direction | 125 pg/mL, goal 95% | 125 pg/mL, goal 90% | 300 pg/mL, goal 95% | 300 pg/mL, goal 90% | Cells within 2 pp (max dev., pp) / specificity range | CI below / above goal |
| --- | --- | --- | --- | --- | --- | --- | --- |
| Prior-shift correction (BBSE), fixed 0.5 rule | G→M | 0.999 [0.994, 1.000]$^‡$ | 0.999 [0.995, 1.000]$^‡$ | 0.953 [0.932, 0.971] | 0.949 [0.926, 0.967]$^‡$ | 1 of 4 (9.9) | 0 / 3 |
| | M→G | 0.546 [0.491, 0.595]$^†$ | 0.531 [0.486, 0.572]$^†$ | 0.434 [0.349, 0.500]$^†$ | 0.461 [0.401, 0.511]$^†$ | 0 of 4 (51.6) | 4 / 0 |
| Quantile mapping of target scores to source | G→M | 0.928 [0.916, 0.945]$^†$ | 0.865 [0.846, 0.884]$^†$ | 0.921 [0.903, 0.937]$^†$ | 0.841 [0.818, 0.866]$^†$ | 0 of 4 (5.9) | 4 / 0 |
| | M→G | 0.961 [0.950, 0.969]$^‡$ | 0.919 [0.903, 0.930]$^‡$ | 0.960 [0.950, 0.969]$^‡$ | 0.929 [0.917, 0.939]$^‡$ | 3 of 4 (2.9) | 0 / 4 |
| **Panel 3. Change in specificity relative to direct transfer, percentage points [95% CI], target ensembles of 3 networks** | | | | | | | |
| Expected sensitivity, isotonic map (primary) | G→M | +15.7 [+13.0, +19.3] | +20.4 [+16.7, +23.7] | +18.0 [+14.4, +21.7] | +19.2 [+16.2, +23.4] | +15.7 to +20.4 | |
| | M→G | −17.8 [−20.7, −14.0] | −18.9 [−21.5, −15.2] | −19.1 [−22.2, −14.6] | −16.9 [−19.9, −13.3] | −19.1 to −16.9 | |
| Expected sensitivity, Platt map | G→M | +14.8 [+11.9, +18.2] | +20.3 [+16.3, +23.5] | +16.7 [+12.6, +20.3] | +19.2 [+16.3, +23.3] | +14.8 to +20.3 | |
| | M→G | −18.0 [−21.0, −14.5] | −19.0 [−21.7, −15.8] | −21.1 [−23.9, −17.6] | −18.7 [−21.7, −16.2] | −21.1 to −18.0 | |
| Expected sensitivity, isotonic, all target scores | G→M | +15.4 [+13.4, +18.0] | +18.8 [+16.8, +21.3] | +17.1 [+13.9, +19.8] | +18.0 [+15.9, +20.9] | +15.4 to +18.8 | |
| | M→G | −17.1 [−19.2, −13.9] | −18.0 [−20.0, −15.2] | −17.6 [−20.4, −14.3] | −14.2 [−16.7, −11.8] | −18.0 to −14.2 | |
| Expected sensitivity, Platt, all target scores | G→M | +14.2 [+11.9, +16.7] | +18.1 [+16.3, +20.7] | +15.4 [+12.0, +18.0] | +18.1 [+15.9, +20.9] | +14.2 to +18.1 | |
| | M→G | −17.1 [−19.4, −14.3] | −18.4 [−20.1, −16.0] | −20.0 [−22.3, −17.3] | −16.7 [−18.8, −15.0] | −20.0 to −16.7 | |
| Source threshold from a binomial lower bound | G→M | −2.0 [−3.0, −1.1] | −1.3 [−1.8, −0.5] | −2.0 [−4.2, −1.0] | −1.7 [−3.1, −0.8] | −2.0 to −1.3 | |
| | M→G | −2.7 [−3.6, −1.1] | −1.4 [−2.0, −0.6] | −2.5 [−3.6, −1.3] | −1.1 [−1.8, −0.6] | −2.7 to −1.1 | |
| Mixture-shift correction | G→M | +1.2 [−1.6, +5.2] | +1.2 [−1.6, +5.6] | +3.0 [−1.4, +8.2] | +2.6 [−1.3, +7.6] | +1.2 to +3.0 | |
| | M→G | +0.0 [−3.8, +3.8] | +0.0 [−3.4, +3.2] | −5.6 [−8.6, −2.1] | −4.4 [−6.6, −1.7] | −5.6 to +0.0 | |
| Prior-shift correction (BBSE), source quantile rule | G→M | −25.1 [−27.7, −21.9] | −39.2 [−41.2, −36.2] | −30.2 [−33.3, −27.7] | −43.0 [−45.7, −39.0] | −43.0 to −25.1 | |
| | M→G | +41.3 [+36.3, +45.6] | +29.1 [+26.4, +31.9] | +32.2 [+28.9, +36.4] | +21.0 [+18.5, +23.5] | +21.0 to +41.3 | |
| Prior-shift correction (BBSE), fixed 0.5 rule | G→M | −17.6 [−23.5, −9.1] | −37.3 [−40.0, −30.9] | +15.0 [+5.5, +22.8] | −2.6 [−10.5, +4.9] | −37.3 to +15.0 | |
| | M→G | +45.9 [+42.1, +49.4] | +28.9 [+26.1, +31.9] | +38.5 [+35.5, +42.1] | +24.2 [+21.7, +26.5] | +24.2 to +45.9 | |
| Quantile mapping of target scores to source | G→M | +19.9 [+15.7, +25.3] | +24.8 [+21.4, +28.9] | +25.6 [+21.0, +29.6] | +26.7 [+23.9, +29.7] | +19.9 to +26.7 | |
| | M→G | −20.0 [−23.7, −16.6] | −22.8 [−26.3, −18.9] | −22.1 [−25.2, −19.0] | −22.8 [−25.9, −19.9] | −22.8 to −20.0 | |
| **Panel 4. Change in specificity relative to direct transfer, percentage points [95% CI], target ensembles of 9 networks** | | | | | | | |
| Expected sensitivity, isotonic map (primary) | G→M | +16.5 [+12.6, +21.4] | +19.5 [+15.9, +23.7] | +17.1 [+13.6, +21.2] | +18.4 [+15.4, +23.0] | +16.5 to +19.5 | |
| | M→G | −17.2 [−20.2, −13.1] | −18.7 [−21.5, −15.1] | −19.1 [−22.4, −14.9] | −17.8 [−20.9, −13.9] | −19.1 to −17.2 | |
| Expected sensitivity, Platt map | G→M | +14.5 [+10.9, +19.7] | +19.1 [+15.5, +23.4] | +16.0 [+11.7, +19.8] | +18.9 [+15.5, +23.1] | +14.5 to +19.1 | |
| | M→G | −17.3 [−20.4, −13.7] | −19.3 [−21.7, −16.0] | −21.5 [−24.1, −17.8] | −19.6 [−22.8, −17.1] | −21.5 to −17.3 | |
| Expected sensitivity, isotonic, all target scores | G→M | +15.9 [+13.7, +18.6] | +18.9 [+16.4, +21.6] | +16.8 [+13.8, +19.6] | +17.4 [+15.5, +20.8] | +15.9 to +18.9 | |
| | M→G | −16.6 [−18.8, −13.3] | −18.0 [−20.0, −15.3] | −17.8 [−20.6, −14.5] | −14.8 [−17.3, −12.3] | −18.0 to −14.8 | |
| Expected sensitivity, Platt, all target scores | G→M | +14.1 [+11.8, +17.0] | +18.4 [+15.9, +21.2] | +14.9 [+11.8, +17.9] | +17.7 [+15.6, +20.9] | +14.1 to +18.4 | |
| | M→G | −16.6 [−19.3, −13.9] | −18.4 [−20.3, −16.2] | −20.3 [−22.5, −17.5] | −17.4 [−19.4, −15.5] | −20.3 to −16.6 | |
| Source threshold from a binomial lower bound | G→M | −2.2 [−3.2, −1.1] | −1.7 [−2.6, −0.7] | −2.6 [−4.2, −1.3] | −2.2 [−3.3, −0.8] | −2.6 to −1.7 | |
| | M→G | −2.6 [−3.4, −1.2] | −1.3 [−1.9, −0.6] | −2.7 [−3.7, −1.3] | −1.2 [−1.8, −0.6] | −2.7 to −1.2 | |
| Mixture-shift correction | G→M | +1.2 [−1.6, +4.9] | +2.2 [−2.2, +6.2] | +3.8 [+0.0, +8.0] | +4.0 [+0.0, +8.4] | +1.2 to +4.0 | |
| | M→G | +1.5 [−2.8, +5.0] | +0.9 [−2.5, +4.2] | −4.6 [−7.9, −1.8] | −3.8 [−6.2, −1.5] | −4.6 to +1.5 | |
| Prior-shift correction (BBSE), source quantile rule | G→M | −25.2 [−27.8, −22.0] | −39.1 [−41.9, −35.9] | −31.4 [−34.6, −28.3] | −43.5 [−46.1, −39.3] | −43.5 to −25.2 | |
| | M→G | +41.3 [+36.4, +46.0] | +29.8 [+27.0, +32.5] | +32.7 [+28.9, +37.0] | +20.8 [+18.5, +23.6] | +20.8 to +41.3 | |
| Prior-shift correction (BBSE), fixed 0.5 rule | G→M | −22.4 [−25.7, −15.4] | −36.7 [−40.2, −31.2] | +12.3 [+3.6, +20.4] | −2.1 [−10.0, +5.9] | −36.7 to +12.3 | |

| Route | Direction | 125 pg/mL, goal 95% | 125 pg/mL, goal 90% | 300 pg/mL, goal 95% | 300 pg/mL, goal 90% | Cells within 2 pp (max dev., pp) / specificity range | CI below / above goal |
|---|---|---|---|---|---|---|---|
| | M→G | +46.4 [+42.4, +50.0] | +29.6 [+26.7, +32.4] | +38.7 [+35.8, +42.4] | +24.1 [+21.8, +26.4] | +24.1 to +46.4 | |
| Quantile mapping of target scores to source | G→M | +21.9 [+17.5, +25.5] | +26.0 [+21.5, +29.7] | +24.9 [+20.7, +29.0] | +26.1 [+23.2, +30.2] | +21.9 to +26.1 | |
| | M→G | −19.2 [−23.0, −15.7] | −22.4 [−25.3, −18.7] | −22.2 [−24.9, −18.8] | −23.6 [−26.7, −20.8] | −23.6 to −19.2 | |
| **Panel 5. Patients per 1,000 in the scoring set ruled out and missed, and negative predictive value [95% CI], target ensembles of 3 networks** | | | | | | | |
| Ruled out per 1,000, direct transfer | G→M | 83 [72, 93] | 138 [128, 149] | 152 [137, 173] | 239 [220, 255] | 83 to 239 | |
| | M→G | 246 [226, 263] | 362 [344, 378] | 386 [363, 406] | 492 [476, 511] | 246 to 492 | |
| Ruled out per 1,000, expected sensitivity (primary) | G→M | 147 [136, 161] | 237 [218, 254] | 248 [233, 269] | 353 [333, 380] | 147 to 353 | |
| | M→G | 142 [127, 164] | 236 [217, 258] | 251 [228, 284] | 362 [340, 392] | 142 to 362 | |
| Missed per 1,000, direct transfer | G→M | 19 [14, 23] | 38 [33, 44] | 15 [12, 20] | 34 [28, 39] | 15 to 38 | |
| | M→G | 63 [55, 72] | 113 [104, 123] | 44 [38, 51] | 72 [65, 79] | 44 to 113 | |
| Missed per 1,000, expected sensitivity (primary) | G→M | 42 [37, 49] | 86 [75, 96] | 36 [31, 43] | 68 [59, 79] | 36 to 86 | |
| | M→G | 28 [23, 35] | 60 [52, 69] | 20 [16, 26] | 39 [34, 47] | 20 to 60 | |
| NPV, direct transfer | G→M | 0.772 [0.742, 0.810] | 0.723 [0.693, 0.748] | 0.899 [0.879, 0.916] | 0.858 [0.841, 0.876] | 0.723 to 0.899 | |
| | M→G | 0.743 [0.722, 0.764] | 0.687 [0.668, 0.704] | 0.885 [0.873, 0.897] | 0.854 [0.843, 0.866] | 0.687 to 0.885 | |
| NPV, expected sensitivity (primary) | G→M | 0.710 [0.683, 0.737] | 0.639 [0.615, 0.663] | 0.854 [0.835, 0.870] | 0.809 [0.789, 0.826] | 0.639 to 0.854 | |
| | M→G | 0.805 [0.776, 0.825] | 0.745 [0.725, 0.768] | 0.920 [0.905, 0.932] | 0.891 [0.877, 0.903] | 0.745 to 0.920 | |

Each cell gives the sensitivity measured in the scoring patients, a random four fifths of the target vendor (8,404 for G→M and 8,426 for M→G), for a threshold chosen on unlabelled scores of the other fifth (all target scores in the two “all target scores” routes) and the source out-of-fold scores. Columns are the cut-points of 125 and 300 pg/mL and the sensitivity goals of 95% and 90%. †, the 95% CI lies entirely below the goal; ‡, entirely above. Last two columns of Panels 1–2: cells within 2 percentage points of the goal (largest absolute deviation, in percentage points); and the number of cells with the 95% CI entirely below the goal / entirely above the goal. Direct transfer deviates in the opposite direction in the two vendors: all four G→M cells lie 2.4 to 4.9 points above the goal and all four M→G cells 5.3 to 8.5 points below it, with intervals excluding the goal. Panel 5: ruled out, patients per 1,000 in the scoring set below the threshold; missed, patients per 1,000 with NT-proBNP at or above the cut-point below the threshold; NPV, negative predictive value; the second-to-last column gives the range over the four cells. BBSE, black-box shift estimation.

**Supplementary Table S29.** Same-patient analyses: sensitivity analyses, size strata and repeat examinations on one vendor.

| Measure | Set or statistic | G→M | M→G |
|---|---|---|---|
| **Panel 1. The 216 patients examined on both vendors (193 with exact NT-proBNP on both examinations)** | | | |
| Spearman correlation of changes | All pairs | 0.450 [0.323, 0.563] | 0.402 [0.268, 0.522] |
| | Without the 4 pairs with a curation record | 0.447 [0.318, 0.565] | 0.399 [0.266, 0.517] |
| | Bootstrap resampling union clusters (214) instead of patients | 0.450 [0.319, 0.562] | 0.402 [0.269, 0.523] |
| Pearson correlation of changes | All pairs | 0.519 [0.388, 0.631] | 0.501 [0.357, 0.621] |
| | Without the 4 pairs with a curation record | 0.519 [0.386, 0.631] | 0.500 [0.351, 0.619] |
| | Bootstrap resampling union clusters (214) instead of patients | 0.519 [0.389, 0.630] | 0.501 [0.354, 0.621] |
| Slope of predicted on measured change | All pairs | 0.392 [0.279, 0.507] | 0.346 [0.238, 0.454] |
| | Without the 4 pairs with a curation record | 0.393 [0.278, 0.511] | 0.346 [0.234, 0.451] |
| | Bootstrap resampling union clusters (214) instead of patients | 0.392 [0.278, 0.505] | 0.346 [0.235, 0.454] |
| MAE of predicted change minus MAE of no change | All pairs | −0.027 [−0.079, +0.025] | −0.015 [−0.064, +0.032] |
| | Without the 4 pairs with a curation record | −0.026 [−0.080, +0.027] | −0.015 [−0.065, +0.034] |
| | Bootstrap resampling union clusters (214) instead of patients | −0.027 [−0.078, +0.025] | −0.015 [−0.066, +0.032] |
| Mean residual difference (predicted minus measured change) | All pairs | +0.049 [−0.024, +0.121] | +0.054 [−0.020, +0.126] |
| | Without the 4 pairs with a curation record | +0.052 [−0.022, +0.127] | +0.055 [−0.019, +0.130] |
| | Bootstrap resampling union clusters (214) instead of patients | +0.049 [−0.023, +0.123] | +0.054 [−0.019, +0.127] |
| ICC(A,1) of the two estimates, 216 pairs | All pairs | 0.781 [0.706, 0.844] | 0.796 [0.731, 0.847] |
| | Without the 4 pairs with a curation record | 0.776 [0.699, 0.839] | 0.792 [0.726, 0.845] |
| | Bootstrap resampling union clusters (214) instead of patients | 0.781 [0.707, 0.845] | 0.796 [0.730, 0.847] |
| ICC(A,1) of the two estimates, 193 pairs | All pairs | 0.752 [0.664, 0.825] | 0.769 [0.693, 0.827] |

| Measure | Set or statistic | G→M | M→G |
| --- | --- | --- | --- |
| | Without the 4 pairs with a curation record | 0.745 [0.654, 0.818] | 0.764 [0.687, 0.826] |
| | Bootstrap resampling union clusters (214) instead of patients | 0.752 [0.664, 0.825] | 0.769 [0.691, 0.829] |
| ICC(A,1) of measured log NT-proBNP, 193 pairs | All pairs | 0.798 [0.725, 0.857] | 0.798 [0.724, 0.856] |
| | Without the 4 pairs with a curation record | 0.790 [0.714, 0.851] | 0.790 [0.714, 0.850] |
| | Bootstrap resampling union clusters (214) instead of patients | 0.798 [0.725, 0.855] | 0.798 [0.724, 0.856] |
| Mean difference of the estimates, M minus G, 193 pairs (measured change not removed) | All pairs | +0.057 [−0.004, +0.121] | +0.062 [+0.004, +0.118] |
| | Without the 4 pairs with a curation record | +0.055 [−0.007, +0.119] | +0.059 [+0.001, +0.118] |
| | Bootstrap resampling union clusters (214) instead of patients | +0.057 [−0.006, +0.120] | +0.062 [+0.004, +0.121] |
| | 39 patients with stable measured NT-proBNP ($\lvert\Delta\text{measured}\rvert \leq 0.1$ log10 units) | −0.014 [−0.106, +0.076] | +0.001 [−0.088, +0.094] |
| **Panel 2. Strata of the size of the measured change (threshold 0.3 log10 units), 193 pairs** | | | |
| $\lvert\Delta\text{measured}\rvert \geq 0.3$ | Pairs | 95 | 95 |
| | Spearman correlation | 0.644 [0.489, 0.765] | 0.584 [0.411, 0.724] |
| | MAE of predicted change minus MAE of no change | −0.216 [−0.291, −0.143] | −0.191 [−0.267, −0.119] |
| | Proportion with the same sign of change | 0.737 [0.648, 0.824] | 0.758 [0.670, 0.842] |
| $\lvert\Delta\text{measured}\rvert < 0.3$ | Pairs | 98 | 98 |
| | Spearman correlation | 0.088 [−0.125, 0.300] | 0.046 [−0.168, 0.248] |
| | MAE of predicted change minus MAE of no change | +0.157 [+0.108, +0.208] | +0.155 [+0.114, +0.198] |
| | Proportion with the same sign of change | 0.542 [0.443, 0.639] | 0.521 [0.420, 0.620] |
| **Panel 3. Repeat examinations on one vendor (patients with at least two eligible records on the target vendor of the networks)** | | | |
| Archive records of officially listed patients on the target vendor | Count | 905 | 922 |
| Patients with a curation record, excluded | Count | 2 | 2 |
| Patients with at least two eligible records | Count | 414 | 441 |
| Patients with exact NT-proBNP on both records of the main pair (analysed) | Count | 371 | 381 |
| Patients with exact NT-proBNP on first and last record | Count | 373 | 380 |
| Adjacent pairs with exact NT-proBNP on both records | Count | 435 | 414 |
| Union clusters | Count | 413 | 435 |
| Main pair (two lowest archive numbers) | Spearman correlation of changes | 0.497 [0.408, 0.574] | 0.391 [0.299, 0.479] |
| | Pearson correlation of changes | 0.567 [0.485, 0.636] | 0.443 [0.358, 0.521] |
| | Slope of predicted on measured change | 0.475 [0.392, 0.559] | 0.293 [0.229, 0.358] |
| | Intercept | +0.013 [−0.024, +0.049] | −0.016 [−0.049, +0.015] |
| | MAE of predicted change minus MAE of no change | −0.029 [−0.064, +0.005] | −0.019 [−0.049, +0.012] |
| First and last record | Spearman correlation of changes | 0.498 [0.408, 0.577] | 0.400 [0.305, 0.487] |
| | Slope | 0.475 [0.394, 0.556] | 0.300 [0.236, 0.367] |
| | MAE of predicted change minus MAE of no change | −0.033 [−0.068, +0.001] | −0.018 [−0.048, +0.013] |
| All adjacent pairs | Spearman correlation of changes | 0.497 [0.410, 0.573] | 0.398 [0.306, 0.485] |
| | Slope | 0.474 [0.392, 0.557] | 0.298 [0.233, 0.365] |
| | MAE of predicted change minus MAE of no change | −0.029 [−0.062, +0.005] | −0.023 [−0.053, +0.008] |
| Within-patient demeaned records | Slope | 0.467 [0.393, 0.542] | 0.312 [0.246, 0.379] |
| Main pair without identical echocardiographic report | Spearman correlation of changes | 0.497 [0.409, 0.575] | 0.386 [0.293, 0.476] |
| Duplicates in the main pair | Identical echocardiographic report / identical NT-proBNP value | 5 / 7 | 8 / 5 |

Panels 1–2: the 216 patients listed on both vendors in the official patient table with eligible records on both; changes are the vendor-M minus vendor-G examination, for the networks trained on one vendor (ensemble of nine). Intervals are 95% patient bootstrap CIs (10,000 replicates); the union-cluster rows resample the 214 union clusters of the 216 patients. Where the measured change was below 0.3 log10 units (98 pairs), the change in the estimate had the same sign as the measured change in 54% (G→M) and 52% (M→G) of pairs; where it was larger (95 pairs), in 74% and 76%. The 39-patient row is the mean difference between the estimates of the two vendors among patients whose measured NT-proBNP changed by at most 0.1 log10 units between the examinations (95% patient bootstrap CI). Panel 3: for repeat examinations on one vendor, the networks trained on the other vendor scored both records of a patient on the target vendor; the main pair is the two records with the lowest archive numbers, which fixes the sign of the change but not the order in time, and the interval between examinations is unknown. MAE, mean absolute error; ICC(A,1), intraclass correlation for absolute agreement.

**Supplementary Table S30.** Irregular rhythm: the groups, the error standardised to the measured NT-proBNP distribution and the nearest-neighbour sensitivity analysis.

| Measure | G→M, irregular | G→M, sinus | M→G, irregular | M→G, sinus |
|---|---|---|---|---|
| **Panel 1. Patients in ECG-classified irregular rhythm and in sinus rhythm (networks trained on the other vendor, ensemble of nine; source threshold for 95% sensitivity unchanged)** | | | | |
| Patients, all / with exact NT-proBNP | 464 / 457 | 8,913 / 8,295 | 321 / 320 | 9,287 / 8,398 |
| $R^2$ within the group | −0.071 [−0.243, 0.071] | 0.523 [0.507, 0.538] | 0.390 [0.297, 0.473] | 0.538 [0.524, 0.553] |
| Mean absolute error, log10 units | 0.455 [0.424, 0.488] | 0.450 [0.442, 0.458] | 0.399 [0.363, 0.436] | 0.426 [0.419, 0.433] |
| Error of guessing the source-vendor median of the same group | 0.450 | 0.740 | 0.536 | 0.676 |
| Error of guessing the median of the target group itself | 0.439 | 0.695 | 0.527 | 0.621 |
| Mean estimate minus measured, log10 units | −0.144 [−0.195, −0.094] | −0.085 [−0.097, −0.073] | −0.069 [−0.126, −0.012] | +0.066 [+0.054, +0.078] |
| Calibration slope | 0.498 [0.410, 0.585] | 0.966 [0.947, 0.985] | 0.930 [0.816, 1.047] | 1.068 [1.046, 1.090] |
| Calibration intercept | +1.705 [+1.427, +1.982] | +0.176 [+0.126, +0.227] | +0.280 [−0.076, +0.629] | −0.237 [−0.291, −0.182] |
| Spearman correlation | 0.463 [0.388, 0.533] | 0.738 [0.728, 0.748] | 0.648 [0.579, 0.707] | 0.698 [0.685, 0.710] |
| NT-proBNP ≥ 300 pg/mL: patients positive / negative | 425 / 39 | 4,857 / 4,056 | 265 / 56 | 3,538 / 5,749 |
| NT-proBNP ≥ 300 pg/mL: AUROC | 0.759 [0.694, 0.821] | 0.883 [0.876, 0.889] | 0.802 [0.743, 0.854] | 0.867 [0.860, 0.875] |
| NT-proBNP ≥ 300 pg/mL: sensitivity at the source threshold | 0.991 [0.980, 0.998] | 0.970 [0.963, 0.975] | 0.985 [0.969, 1.000] | 0.881 [0.864, 0.898] |
| NT-proBNP ≥ 300 pg/mL: specificity at the source threshold | 0.051 [0.000, 0.132] | 0.345 [0.312, 0.382] | 0.125 [0.038, 0.211] | 0.611 [0.577, 0.635] |
| NT-proBNP ≥ 125 pg/mL: patients positive / negative | 446 / 18 | 6,409 / 2,504 | 302 / 19 | 5,380 / 3,907 |
| NT-proBNP ≥ 125 pg/mL: AUROC | 0.784[a] | 0.862 [0.854, 0.869] | 0.827[a] | 0.821 [0.812, 0.829] |
| NT-proBNP ≥ 125 pg/mL: sensitivity at the source threshold | 0.998[a] | 0.975 [0.968, 0.980] | 0.997[a] | 0.882 [0.869, 0.897] |
| NT-proBNP ≥ 125 pg/mL: specificity at the source threshold | 0.056[a] | 0.260 [0.232, 0.287] | 0.105[a] | 0.478 [0.445, 0.510] |
| Model error minus error of guessing the source median, irregular group (2,000 patient resamples) | +0.005 [−0.044, +0.043] | | −0.137 [−0.185, −0.093] | |
| **Panel 2. Error of irregular rhythm against sinus rhythm standardised to the measured NT-proBNP bins of the irregular group (Supplementary Note 3)** | | | | |
| Irregular-rhythm patients (exact NT-proBNP) | 457 | | 320 | |
| Sinus-rhythm reference patients | 8,295 | | 8,398 | |
| Share of the irregular group on common support | 1.000 [1.000, 1.000] | | 1.000 [1.000, 1.000] | |
| Effective sample size of the standardised sinus group | 5,034 | | 4,223 | |
| MAE, irregular group | 0.455 [0.424, 0.488] | | 0.399 [0.363, 0.436] | |
| MAE, sinus group standardised to the irregular bins | 0.499 [0.481, 0.518] | | 0.432 [0.412, 0.455] | |
| Difference (irregular minus standardised sinus) | −0.044 [−0.078, −0.010] | | −0.034 [−0.069, +0.000] | |
| MAE, sinus group, unstandardised | 0.450 [0.442, 0.458] | | 0.426 [0.419, 0.433] | |
| Difference without standardisation (irregular minus sinus) | +0.005 [−0.027, +0.039] | | −0.027 [−0.064, +0.010] | |
| $R^2$, sinus group standardised to the irregular bins | −0.052 [−0.168, 0.041] | | 0.326 [0.241, 0.392] | |
| Calibration slope, sinus group standardised | 0.589 [0.539, 0.637] | | 0.810 [0.737, 0.882] | |
| Variance of measured log NT-proBNP, standardised sinus group | 0.396 [0.350, 0.439] | | 0.467 [0.399, 0.540] | |
| **Panel 3. Nearest-neighbour matching on the measured NT-proBNP: error of irregular rhythm minus error of matched sinus patients** | | | | |
| Ties to the smaller record number | −0.027 [−0.070, +0.033] | | −0.029 [−0.086, +0.021] | |
| Irregular patients matched / patients with an equal-distance tie | 457 / 97 | | 320 / 129 | |

Panel 1: the group of irregular rhythm is the ECG-derived class (RR-interval coefficient of variation of at least 0.12 without P waves) and is not confirmed atrial fibrillation. Thresholds are the source out-of-fold thresholds for 95% sensitivity (log10 2.012 and 2.253 for 300 pg/mL, G→M and M→G; 1.892 and 2.087 for 125 pg/mL). [a] Point estimate without interval; the 125 pg/mL values in irregular rhythm rest on 18 (G→M) and 19 (M→G) negative patients. Panel 2 weights the sinus-rhythm patients to the distribution of measured NT-proBNP in the irregular group, which conditions on the quantity being estimated; it does not test whether the estimate discriminates within the group (Supplementary Note 3). In Panel 3, ties between equidistant neighbours were assigned to the smaller record number. Intervals are 95% patient-cluster bootstrap CIs, except the model-minus-guess row (2,000 patient resamples).

**Supplementary Table S31.** Matched three-versus-three comparison with target-vendor networks: all variants, fold offsets, single seeds and other endpoints.

| Variant or subset | G→M: cross-vendor | G→M: target-vendor | G→M: difference [95% CI] | M→G: cross-vendor | M→G: target-vendor | M→G: difference [95% CI] |
|---|---|---|---|---|---|---|
| **Panel 1. Log NT-proBNP: cross-vendor networks minus networks trained on the target vendor (out-of-fold), $R^2$** | | | | | | |
| Three versus three, fold offset 0 (primary) | 0.501 | 0.542 | −0.041 [−0.050, −0.033] | 0.533 | 0.546 | −0.013 [−0.021, −0.005] |
| Three versus three, fold offset 1 | 0.504 | 0.542 | −0.038 [−0.047, −0.030] | 0.537 | 0.546 | −0.010 [−0.018, −0.002] |
| Three versus three, fold offset 2 | 0.501 | 0.542 | −0.041 [−0.050, −0.032] | 0.535 | 0.546 | −0.012 [−0.020, −0.004] |
| Three versus three, mean over the three offsets | 0.502 | 0.542 | −0.040 [−0.048, −0.032] | 0.535 | 0.546 | −0.011 [−0.019, −0.004] |

| Variant or subset | G→M: cross-vendor | G→M: target-vendor | G→M: difference [95% CI] | M→G: cross-vendor | M→G: target-vendor | M→G: difference [95% CI] |
|---|---|---|---|---|---|---|
| Single seed 730101, one network per fold, offset 0 | 0.471 | 0.505 | −0.035 [−0.046, −0.024] | 0.512 | 0.515 | −0.002 [−0.012, +0.008] |
| Single seed 730101, one network per fold, offset 1 | 0.467 | 0.505 | −0.039 [−0.050, −0.027] | 0.511 | 0.515 | −0.003 [−0.014, +0.007] |
| Single seed 730101, one network per fold, offset 2 | 0.461 | 0.505 | −0.045 [−0.056, −0.034] | 0.511 | 0.515 | −0.004 [−0.015, +0.007] |
| Single seed 730102, one network per fold, offset 0 | 0.465 | 0.509 | −0.044 [−0.055, −0.034] | 0.501 | 0.513 | −0.013 [−0.023, −0.003] |
| Single seed 730102, one network per fold, offset 1 | 0.473 | 0.509 | −0.036 [−0.048, −0.025] | 0.508 | 0.513 | −0.006 [−0.016, +0.005] |
| Single seed 730102, one network per fold, offset 2 | 0.473 | 0.509 | −0.036 [−0.048, −0.025] | 0.508 | 0.513 | −0.006 [−0.017, +0.005] |
| Single seed 730103, one network per fold, offset 0 | 0.466 | 0.514 | −0.048 [−0.060, −0.036] | 0.498 | 0.523 | −0.025 [−0.037, −0.014] |
| Single seed 730103, one network per fold, offset 1 | 0.471 | 0.514 | −0.043 [−0.055, −0.031] | 0.501 | 0.523 | −0.022 [−0.034, −0.011] |
| Single seed 730103, one network per fold, offset 2 | 0.470 | 0.514 | −0.044 [−0.056, −0.031] | 0.496 | 0.523 | −0.027 [−0.039, −0.016] |
| **Panel 2. Other endpoints, three versus three at fold offset 0: cross-vendor minus target-vendor networks ($R^2$; AUROC for NYHA III–IV)** | | | | | | |
| Log NT-proBNP, mean absolute error | 0.458 | 0.444 | +0.014 [+0.010, +0.019] | 0.432 | 0.422 | +0.010 [+0.006, +0.014] |
| SPAP, $R^2$ | 0.371 | 0.405 | −0.034 [−0.047, −0.021] | 0.365 | 0.351 | +0.014 [−0.002, +0.030] |
| LAD, $R^2$ | 0.295 | 0.314 | −0.019 [−0.028, −0.010] | 0.267 | 0.293 | −0.026 [−0.036, −0.017] |
| LVEF, $R^2$ | 0.558 | 0.579 | −0.021 [−0.030, −0.013] | 0.566 | 0.566 | +0.000 [−0.008, +0.008] |
| NYHA III–IV, AUROC | 0.719 | 0.724 | −0.005 [−0.009, −0.002] | 0.742 | 0.742 | +0.000 [−0.003, +0.004] |

Patients with the label of the endpoint in the target test set (9,784 exact NT-proBNP values for G→M, 9,566 for M→G). “Cross-vendor” networks were trained on the source vendor; “target-vendor” networks are the out-of-fold networks of the target vendor, each fitted on about two thirds of its patients. Three versus three uses three networks on each side (the three seeds at one fold offset). Differences are cross-vendor minus target-vendor; intervals are 95% patient-cluster bootstrap CIs. Re-estimation of normalisation statistics and averaging of windows are in Supplementary Tables S22 and S23.

**Supplementary Table S32.** Matched three-versus-three comparison (log NT-proBNP) with the target patients weighted to the case mix of the source vendor. Differences are cross-vendor minus target-vendor networks.

| Weighting of the target patients | ESS | $R^2$: cross-vendor / target-vendor | $\Delta R^2$ [95% CI] | $\Delta r^2$ [95% CI] | Δmean-bias / Δslope penalty | $\Delta R^2$ after target-side recalibration [95% CI] | ΔSpearman [95% CI] | ΔAUROC, NT-proBNP ≥300 pg/mL [95% CI] |
|---|---|---|---|---|---|---|---|---|
| **Panel 1. G→M, target patients with exact NT-proBNP (9,784), weighted to the source vendor (9,566 patients)** | | | | | | | | |
| Unweighted (target-vendor case mix; the main comparison) | 9,784 | 0.501 / 0.542 | −0.041 [−0.050, −0.033] | −0.027 [−0.034, −0.020] | +0.012 / +0.002 | −0.027 [−0.034, −0.020] | −0.014 [−0.019, −0.010] | −0.005 [−0.008, −0.002] |
| Age (4 groups) and sex | 9,610 | 0.509 / 0.548 | −0.039 [−0.048, −0.031] | −0.027 [−0.034, −0.020] | +0.011 / +0.002 | −0.027 [−0.034, −0.020] | −0.014 [−0.019, −0.010] | −0.005 [−0.008, −0.002] |
| ECG-observable covariates, 32 features, logistic density ratio (no outcome)[a] | 8,174 | 0.492 / 0.531 | −0.039 [−0.048, −0.030] | −0.026 [−0.033, −0.018] | +0.013 / +0.000 | −0.026 [−0.033, −0.018] | −0.013 [−0.019, −0.007] | −0.006 [−0.009, −0.001] |
| ECG rhythm class × heart-rate quartile (no outcome) | 9,354 | 0.502 / 0.540 | −0.038 [−0.046, −0.030] | −0.026 [−0.033, −0.019] | +0.011 / +0.001 | −0.026 [−0.033, −0.019] | −0.013 [−0.018, −0.009] | −0.005 [−0.009, −0.002] |
| Measured NT-proBNP (8 bins) × age (4 groups) × sex (outcome included) | 8,301 | 0.521 / 0.507 | +0.013 [+0.004, +0.022] | −0.010 [−0.017, −0.002] | −0.024 / +0.002 | −0.010 [−0.017, −0.002] | −0.001 [−0.007, +0.004] | −0.002 [−0.005, +0.002] |
| Measured NT-proBNP (5 bins) × age (3 groups) × sex | 8,401 | 0.522 / 0.510 | +0.011 [+0.003, +0.020] | −0.009 [−0.017, −0.002] | −0.023 / +0.002 | −0.009 [−0.017, −0.002] | −0.002 [−0.007, +0.004] | −0.002 [−0.005, +0.002] |
| Measured NT-proBNP (8 bins) only | 8,534 | 0.517 / 0.505 | +0.012 [+0.003, +0.021] | −0.012 [−0.020, −0.005] | −0.026 / +0.001 | −0.012 [−0.020, −0.005] | −0.004 [−0.010, +0.001] | −0.003 [−0.007, +0.000] |
| Measured NT-proBNP × age × sex, weights capped at 5 or 20[b] | 8,301 | 0.521 / 0.507 | +0.013 [+0.004, +0.022] | −0.010 [−0.017, −0.002] | −0.024 / +0.002 | −0.010 [−0.017, −0.002] | −0.001 [−0.007, +0.004] | −0.002 [−0.005, +0.002] |
| **Panel 2. M→G, target patients with exact NT-proBNP (9,566), weighted to the source vendor (9,784 patients)** | | | | | | | | |
| Unweighted (target-vendor case mix; the main comparison) | 9,566 | 0.533 / 0.546 | −0.013 [−0.021, −0.005] | −0.009 [−0.016, −0.002] | +0.002 / +0.001 | −0.009 [−0.016, −0.002] | −0.015 [−0.021, −0.010] | −0.007 [−0.010, −0.004] |
| Age (4 groups) and sex | 9,363 | 0.533 / 0.544 | −0.011 [−0.019, −0.002] | −0.009 [−0.016, −0.001] | +0.001 / +0.001 | −0.009 [−0.016, −0.001] | −0.016 [−0.021, −0.010] | −0.007 [−0.010, −0.003] |
| ECG-observable covariates, 32 features, logistic density ratio (no outcome)[a] | 8,066 | 0.566 / 0.570 | −0.005 [−0.013, +0.004] | −0.002 [−0.010, +0.005] | +0.000 / +0.003 | −0.002 [−0.010, +0.006] | −0.007 [−0.012, −0.003] | −0.005 [−0.008, −0.001] |
| ECG rhythm class × heart-rate quartile (no outcome) | 8,988 | 0.545 / 0.555 | −0.010 [−0.019, −0.002] | −0.007 [−0.014, +0.001] | +0.002 / +0.002 | −0.007 [−0.014, +0.001] | −0.012 [−0.017, −0.007] | −0.006 [−0.009, −0.002] |
| Measured NT-proBNP (8 bins) × age (4 groups) × sex (outcome included) | 8,047 | 0.542 / 0.510 | +0.033 [+0.023, +0.042] | +0.005 [−0.003, +0.013] | −0.030 / +0.002 | +0.005 [−0.003, +0.013] | −0.002 [−0.007, +0.004] | −0.003 [−0.007, +0.000] |
| Measured NT-proBNP (5 bins) × age (3 groups) × sex | 8,115 | 0.545 / 0.513 | +0.033 [+0.023, +0.042] | +0.005 [−0.003, +0.013] | −0.030 / +0.003 | +0.005 [−0.003, +0.014] | −0.001 [−0.006, +0.004] | −0.003 [−0.007, +0.000] |
| Measured NT-proBNP (8 bins) only | 8,322 | 0.546 / 0.515 | +0.031 [+0.023, +0.040] | +0.003 [−0.005, +0.011] | −0.031 / +0.002 | +0.003 [−0.005, +0.011] | −0.004 [−0.009, +0.001] | −0.005 [−0.008, −0.002] |

| **Weighting of the target patients** | **ESS** | **$R^2$: cross-vendor / target-vendor** | **$\Delta R^2$ [95% CI]** | **$\Delta r^2$ [95% CI]** | **Δmean-bias / Δslope penalty** | **$\Delta R^2$ after target-side recalibration [95% CI]** | **ΔSpearman [95% CI]** | **ΔAUROC, NT-proBNP ≥300 pg/mL [95% CI]** |
|---|---|---|---|---|---|---|---|---|
| Measured NT-proBNP × age × sex, weights capped at 5 or 20[b] | 8,047 | 0.542 / 0.510 | +0.033 [+0.023, +0.042] | +0.005 [−0.003, +0.013] | −0.030 / +0.002 | +0.005 [−0.003, +0.013] | −0.002 [−0.007, +0.004] | −0.003 [−0.007, +0.000] |

The patients are those of the main matched comparison (Supplementary Table S31, fold offset 0) with exact NT-proBNP. The weight of a cell was the share of the source-vendor patients with exact NT-proBNP divided by the share of the target patients, capped at 10 unless stated; bins are quantiles of the source vendor and age groups are under 50, 50–64, 65–74 and 75 years or older (coarse grid: under 55, 55–69, 70 or older). All target cells had source support and no weight hit the cap (largest weights 2.1 and 2.7 for the outcome-weighted row). ESS, Kish effective sample size of the weighted target patients. $R^2 = r^2 -$ mean-bias penalty − slope penalty, where $r^2$ is the squared correlation of estimate and measured value (the $R^2$ reachable by a linear recalibration on the same patients), the mean-bias penalty is the squared difference between the mean estimate and the mean measured value divided by the variance of the measured values, and the slope penalty is the variance of the estimate times the squared deviation of the calibration slope from 1, divided by the same variance; $\Delta R^2 = \Delta r^2 - \Delta$mean-bias penalty − Δslope penalty. Target-side recalibration fitted an affine map of the estimate to the measured value on four fifths of the target patients under the row’s weights, applied it to the remaining fifth (five folds, patient-level, seed 20261210) and was done for both network types; fitting the map without weights gave −0.013 and +0.004 for the outcome-weighted row. Weighted Spearman correlation and AUROC were computed in the same patients. Weighting by measured NT-proBNP conditions on the outcome: it moves the mean measured value of the target patients toward that of the source and, because the estimates of the target-vendor networks follow the measured values only in part, shifts the relative mean-bias penalty of the two network types (in the outcome-weighted rows the mean-bias penalty of the cross-vendor networks minus that of the target-vendor networks is −0.024 in G→M and −0.030 in M→G; these are differences between the two network types after weighting, not changes from the unweighted rows), so the sign of $\Delta R^2$ in that row depends on the outcome mix of the evaluation cohort; the rows without the outcome are the weightings that leave the outcome free. Intervals are percentile 95% CIs from 10,000 patient bootstrap replicates in which target and source patients were resampled and the weights re-estimated; the unweighted row reproduces Supplementary Table S31. The columns $\Delta R^2$ after target-side recalibration and $\Delta r^2$ agree closely by construction, because an affine recalibration fitted on the same patients attains the squared correlation up to cross-fitting error. [a]Age, sex, heart rate, QRS duration, Fridericia-corrected QT interval, frontal axis, Sokolow–Lyon and Cornell voltages, three rhythm flags, RR coefficient of variation and 20 vectorcardiographic, rhythm and P-wave features; the density ratio was refitted in each of 1,000 bootstrap replicates (the other rows use 10,000), with the original quantile cut-points held fixed throughout. [b]Identical to the capped-at-10 row to the third decimal.

**Supplementary Table S33.** Occlusion controls and Shapley shares of the mechanism analyses (band-limited ResNet1D-SE ensemble, log NT-proBNP).

| Condition | G→M | M→G |
| --- | --- | --- |
| **Panel 1. Test-time occlusion: loss in target $R^2$ [95% CI] (intact ensemble: 0.514 and 0.545)** | | |
| P wave and PR segment | 0.005 [0.002, 0.008] | 0.030 [0.026, 0.034] |
| QRS complex | 0.463 [0.444, 0.481] | 0.308 [0.295, 0.321] |
| ST–T segment | 0.107 [0.098, 0.115] | 0.084 [0.077, 0.092] |
| Shifted control, P-wave length | 0.071 [0.063, 0.078] | 0.026 [0.021, 0.032] |
| Shifted control, QRS length | 0.007 [0.006, 0.008] | 0.000 [−0.001, 0.001] |
| Shifted control, ST–T length | 0.204 [0.189, 0.220] | 0.161 [0.148, 0.174] |
| **Panel 2. Remove-and-retrain: loss in target $R^2$ [95% CI]** | | |
| P wave and PR segment | 0.006 [0.003, 0.010] | 0.015 [0.011, 0.019] |
| QRS complex | 0.042 [0.034, 0.050] | 0.061 [0.055, 0.069] |
| ST–T segment | 0.024 [0.017, 0.031] | 0.032 [0.026, 0.038] |
| Shifted control, ST–T length | 0.040 [0.033, 0.047] | 0.067 [0.059, 0.075] |
| **Panel 3. Share of the QRS–T geometry and repolarisation group in the Shapley decomposition** | | |
| Network estimate, over the gain above the intercept-only model (main text) | 39.5% | 37.6% |
| Network estimate, after centring on the target mean | 41.6% | 39.1% |
| Measured NT-proBNP, over the gain above the intercept-only model | 39.0% | 36.8% |
| Measured NT-proBNP, after centring on the target mean | 41.6% | 38.3% |
| Intercept-only target $R^2$ of the network estimate (full-model $R^2$) | −0.171 (0.580) | −0.211 (0.581) |

Panels 1 and 2 give the loss of target $R^2$ for log NT-proBNP when the segment is replaced by a straight line in the 12 leads (intact minus occluded). The shifted controls move the windows of each segment by half the median RR interval, wrapping around the end of the recording, so the windows keep the length of their segment; the QRS-length control lay mostly in the TP interval, whereas the longer controls can reach other segments. The shifted ST–T window cost more than the ST–T occlusion itself in both panels. Panel 3: the intercept-only model has a negative target $R^2$ because the mean estimate differs between vendors, so the shares in the main text are taken over the gain above it; centring on the target mean gives the shares below. Intervals come from 2,000 patient-cluster bootstrap replicates.

**Supplementary Table S34.** Counts behind the paired comparisons of networks with the standard ECG and VCG-feature models in the main text.

| Comparison | All | log NT-proBNP | SPAP | LAD | LVEF | NYHA III–IV | Smallest lower CI limit |
| --- | --- | --- | --- | --- | --- | --- | --- |
| Networks over standard ECG model: lower 95% CI limit above zero | 80 of 80 | 16 of 16 | 16 of 16 | 16 of 16 | 16 of 16 | 16 of 16 | 0.039 (NYHA III–IV, M→G, preserved EF; ResNet1D-SE, raw input) |
| Networks over VCG-feature model: lower 95% CI limit above zero | 75 of 80 | 16 of 16 | 16 of 16 | 11 of 16 | 16 of 16 | 16 of 16 | −0.028 (LAD, M→G, preserved EF; ResNet1D-SE, raw input) |

Each comparison is a paired difference (network minus baseline) in $R^2$ (continuous endpoints) or AUROC (NYHA class III–IV) with a 95% patient-cluster bootstrap CI, for 4 splits (two directions, overall and preserved ejection fraction), 5 endpoints and 4 network configurations (ResNet1D-SE and InceptionTime1D, raw and band-limited input), 80 per baseline. The comparisons with the HGB models (16 of 16 for log NT-proBNP) are in Supplementary Tables S11 and S12.

**Supplementary Table S35.** Tuned and ensembled echocardiographic benchmarks on the target vendor.

| Direction | Endpoint | HGB, fixed parameters [95% CI] | HGB, tuned [95% CI] | HGB–linear ensemble [95% CI] |
| --- | --- | --- | --- | --- |
| G→M | log NT-proBNP ($R^2$) | 0.424 [0.406, 0.441] | 0.424 [0.406, 0.442] | 0.414 [0.396, 0.432] |
| G→M | NYHA III–IV (AUROC) | 0.731 [0.721, 0.740] | 0.730 [0.721, 0.740] | 0.733 [0.724, 0.743] |
| M→G | log NT-proBNP ($R^2$) | 0.436 [0.420, 0.452] | 0.438 [0.422, 0.454] | 0.425 [0.409, 0.439] |
| M→G | NYHA III–IV (AUROC) | 0.742 [0.732, 0.752] | 0.741 [0.731, 0.751] | 0.742 [0.732, 0.752] |

| Direction | Endpoint | Network | Network minus tuned HGB [95% CI] | Network minus ensemble [95% CI] |
| --- | --- | --- | --- | --- |
| G→M | log NT-proBNP ($R^2$) | 0.514 | +0.090 [+0.073, +0.108] | +0.100 [+0.083, +0.117] |
| G→M | NYHA III–IV (AUROC) | 0.721 | −0.009 [−0.016, −0.001] | −0.012 [−0.019, −0.004] |
| M→G | log NT-proBNP ($R^2$) | 0.545 | +0.107 [+0.092, +0.122] | +0.121 [+0.106, +0.135] |
| M→G | NYHA III–IV (AUROC) | 0.744 | +0.003 [−0.005, +0.011] | +0.002 [−0.005, +0.010] |

Inputs: age, sex and the 20 echocardiographic measurements listed in the Methods (including SPAP and right atrial area) for the fixed-parameter HGB; the tuned HGB and the ensemble used the same inputs plus the E/A ratio and left ventricular mass. The right-hand columns are network minus tuned HGB and network minus the HGB–linear ensemble. Tuning: 72 configurations (learning rate, leaves, minimum leaf size, iterations, L2 penalty) by 5-fold patient-grouped cross-validation on the source vendor only. Ensemble: mean of five tuned HGB models with feature subsampling and a ridge or logistic model on standardised, median-imputed inputs with missing-value indicators. Network: band-limited ResNet1D-SE, three-seed ensemble. Paired patient bootstrap, 10,000 replicates, on the test sets of Supplementary Table S11.

**Supplementary Table S36.** NT-proBNP thresholds for atrial fibrillation in irregular and sinus rhythm.

| Direction | Cut (pg/mL) | Rhythm | n (positive, prevalence) | AUROC [95% CI] | Sensitivity [95% CI] | Specificity [95% CI] |
| --- | --- | --- | --- | --- | --- | --- |
| G→M | 660 | irregular | 464 (368, prevalence 0.79) | 0.741 [0.687, 0.792] | 0.935 [0.879, 0.966] | 0.240 [0.151, 0.389] |
| G→M | 660 | sinus | 8,913 (3,726, prevalence 0.42) | 0.891 [0.884, 0.898] | 0.929 [0.915, 0.939] | 0.597 [0.563, 0.640] |
| G→M | 365 | irregular | 464 (417, prevalence 0.90) | 0.715 [0.642, 0.783] | 0.947 [0.912, 0.970] | 0.149 [0.021, 0.293] |
| G→M | 365 | sinus | 8,913 (4,574, prevalence 0.51) | 0.887 [0.880, 0.893] | 0.940 [0.930, 0.950] | 0.509 [0.482, 0.544] |
| M→G | 660 | irregular | 321 (205, prevalence 0.64) | 0.824 [0.776, 0.869] | 0.898 [0.834, 0.939] | 0.526 [0.393, 0.670] |
| M→G | 660 | sinus | 9,287 (2,368, prevalence 0.25) | 0.910 [0.903, 0.916] | 0.861 [0.842, 0.881] | 0.793 [0.772, 0.812] |
| M→G | 365 | irregular | 321 (257, prevalence 0.80) | 0.813 [0.758, 0.862] | 0.864 [0.807, 0.907] | 0.516 [0.362, 0.673] |
| M→G | 365 | sinus | 9,287 (3,196, prevalence 0.34) | 0.882 [0.874, 0.889] | 0.839 [0.822, 0.854] | 0.742 [0.723, 0.766] |

660 and 365 pg/mL are the HFA-PEFF NT-proBNP thresholds for patients in atrial fibrillation. Rhythm is ECG-classified as in Supplementary Note 3. Band-limited ResNet1D-SE ensemble of nine networks. The operating threshold was set on source-vendor out-of-fold predictions of the same rhythm group for 90% sensitivity and applied unchanged to the target vendor. Patient bootstrap, 10,000 replicates, re-deriving the threshold in each.

### Supplementary Figures

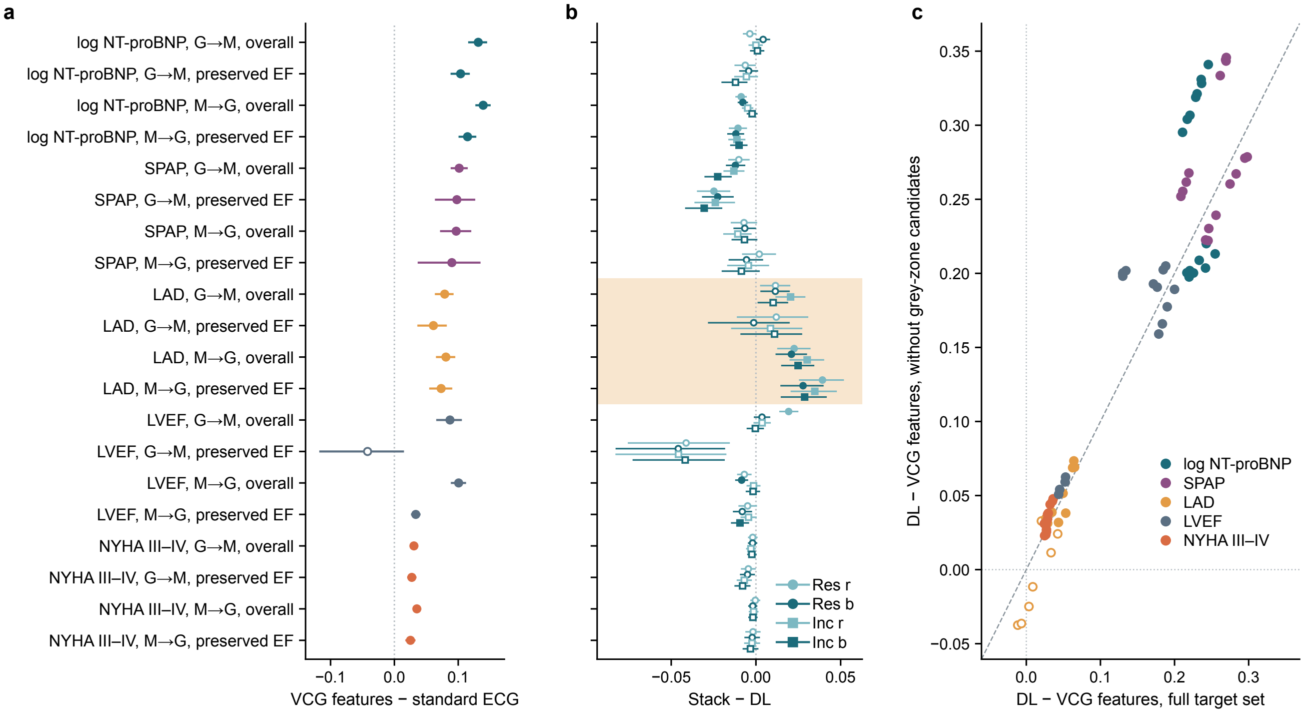



**Supplementary Fig. S1. Vectorcardiographic features, stacking and grey-zone sensitivity.** **a**, VCG-feature model minus standard ECG for the 20 comparisons, with 95% CIs; filled markers are significant after Holm correction over 60 tests (minimum adjusted $P = 0.0060$). **b**, Stack minus DL for four DL configurations in the four splits, with 95% CIs; filled markers are significant after Holm correction over the 400 ensemble contrasts, and LAD rows are shaded. **c**, DL minus the VCG-feature model in the full target sets versus the sets without grey-zone candidates, for 80 comparisons; filled markers have a CI above zero after exclusion. Res and Inc, ResNet1D-SE (circles) and InceptionTime1D (squares) with raw (r, light) or band-limited (b, dark) input.

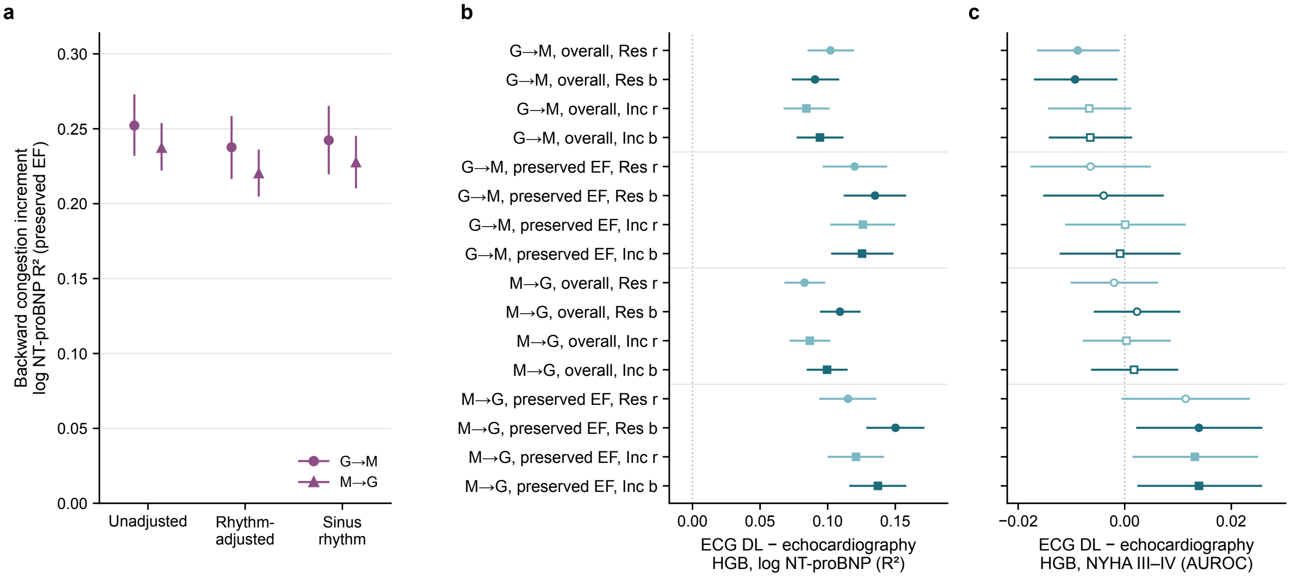


**Supplementary Fig. S2. Backward congestion axis and comparison with the echocardiographic report.** **a**, Increment in log NT-proBNP $R^2$ from adding LAD, SPAP, RA and LVM to age, sex and LVEF in preserved ejection fraction, without and with ECG-derived rhythm adjustment and within ECG-classified sinus rhythm. **b**, DL minus the HGB echocardiographic model for log NT-proBNP ($R^2$) across 16 combinations of direction, stratum, architecture and input, with paired 95% CIs. **c**, The same comparison for NYHA class III–IV (AUROC). Filled markers have a 95% CI excluding zero.

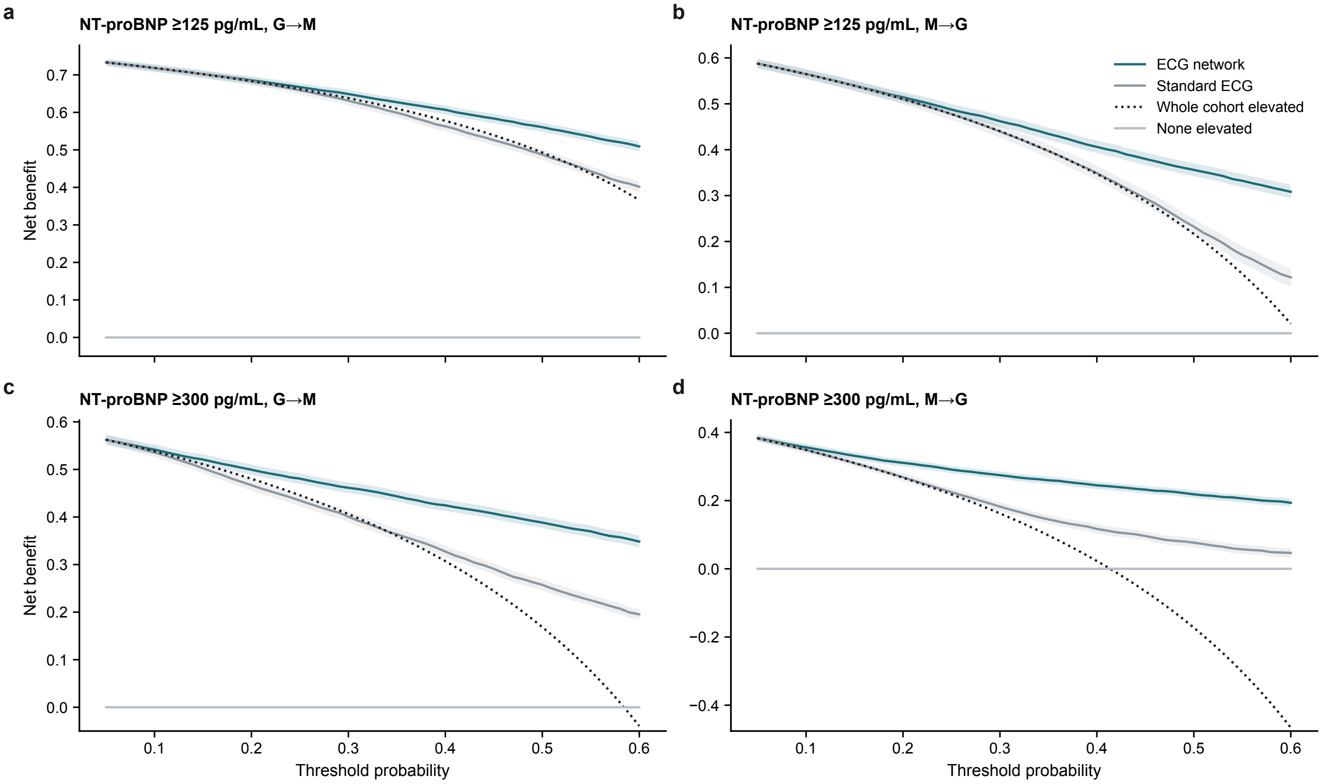


**Supplementary Fig. S3.** Decision curves for NT-proBNP of at least 125 and 300 pg/mL on the target vendor: net benefit of the network and the standard ECG model, with probabilities from logistic maps fitted on the source vendor, and of classifying the whole cohort or no patient as elevated.

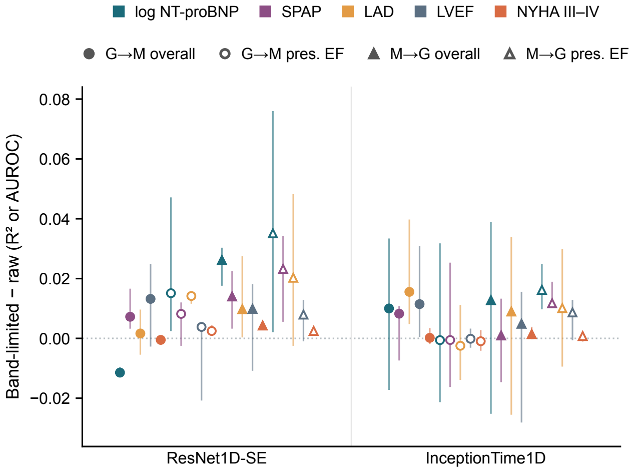


**Supplementary Fig. S4.** Change in ensemble $R^2$ or AUROC from band-limiting the input for the two architectures, over five endpoints and four splits; points are ensemble differences and vertical lines the range of single-seed differences.

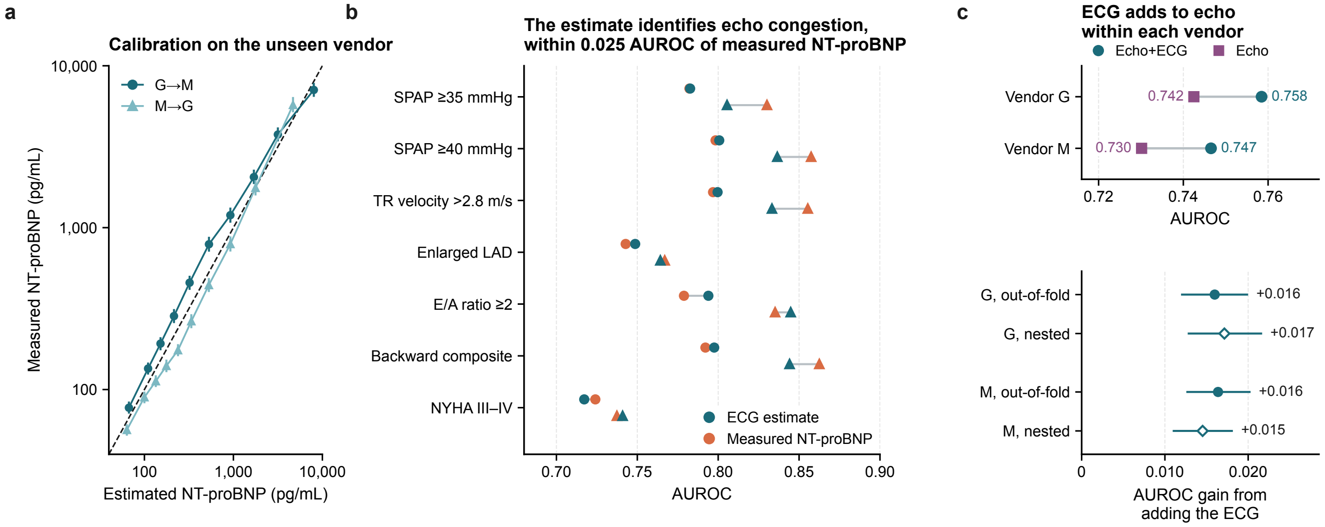


**Supplementary Fig. S5. Calibration, congestion labels and NYHA increment.** **a**, Mean measured NT-proBNP in deciles of the estimate against the mean estimate. **b**, AUROC for echocardiographic congestion labels (SPAP, TR velocity, LAD, E/A ratio, backward congestion composite) and NYHA class III–IV of the network estimate and of measured NT-proBNP on the same patients. **c**, Top, AUROC for NYHA class III–IV of an age, sex and echocardiography model without (square) and with (circle) the ECG probability within each vendor; bottom, gain in AUROC with out-of-fold and with nested ECG scores. Circles, G→M; triangles, M→G (a, b); 95% patient-cluster bootstrap CIs. The composite and its components are defined in the note to Supplementary Table S18; TR, tricuspid regurgitation.

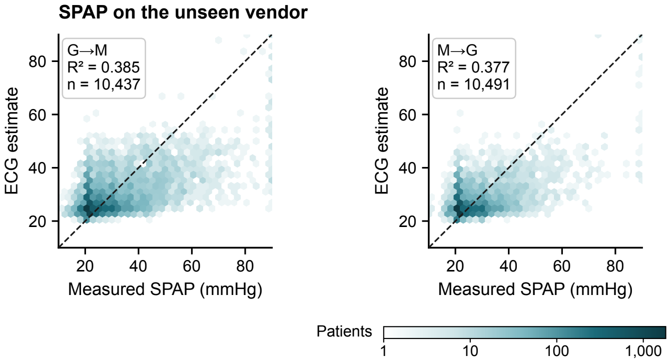



**Supplementary Fig. S6. Cross-vendor estimates of SPAP.** ECG estimate against measured SPAP on the target vendor for CrossBNP, the band-limited ResNet1D-SE ensemble of nine networks (three seeds, three folds), overall cohort; hexagon shading is the logarithm of the patient count and the dashed line marks identity. The axis range is 10–90 mmHg, with 101 and 58 points beyond it drawn in the border cells; the cluster at 21 mmHg is the value reported for a tricuspid regurgitation velocity of 2.0 m/s.

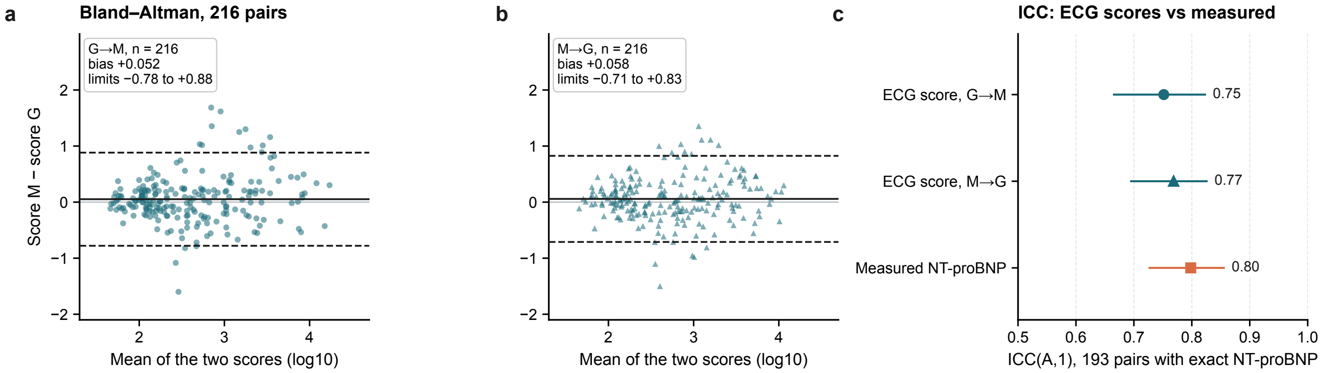



**Supplementary Fig. S7. Agreement of the estimates from two recordings of the same patient.** **a**,**b**, Bland–Altman plots of the estimates of the two recordings in the 216 paired patients (bias and limits of agreement, vendor-M minus vendor-G recording), for the G→M (**a**) and M→G (**b**) networks. **c**, Intraclass correlation of the estimates and of measured NT-proBNP in the 193 patients with exact values on both examinations, with 95% patient bootstrap CIs (Supplementary Table S29).

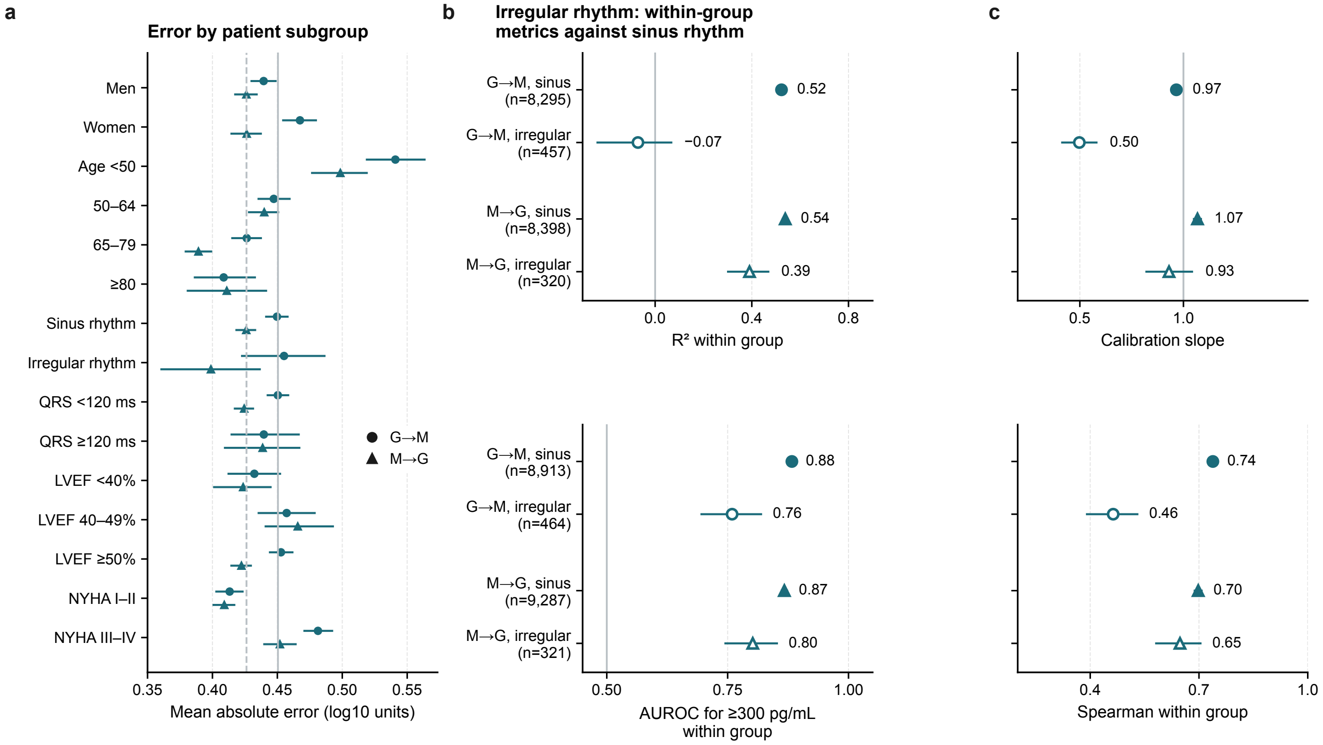


**Supplementary Fig. S8. Subgroups and irregular rhythm.** **a**, Mean absolute error by patient subgroup; the lines mark the overall error of each direction. **b**,**c**, $R^2$ within group and AUROC (**b**), calibration slope and Spearman correlation (**c**); AUROC for NT-proBNP of at least 300 pg/mL, in sinus and ECG-classified irregular rhythm; open symbols, irregular rhythm. $R^2$, slope and Spearman correlation use patients with exact NT-proBNP; the AUROC uses all patients whose 300 pg/mL classification is determinable (464 and 8,913 patients in irregular and sinus rhythm for G→M, 321 and 9,287 for M→G; Supplementary Table S30). Circles mark G→M and triangles M→G; intervals are 95% patient-cluster bootstrap CIs.
